# Population aging and progress toward the End TB Strategy targets in Brazil, 1990–2035

**DOI:** 10.64898/2026.12.18.26370858

**Authors:** Ana Paula Fioravanti Schacht, Vanessa da Silva Corralo, Junir Antonio Lutinski, Thiago André Carniel

## Abstract

This study aimed to forecast tuberculosis (TB) incidence and deaths in Brazil through 2035 and quantify the contribution of population aging to changes in the End TB Strategy target indicators. Global Burden of Disease Study 2023 estimates for 1990–2023 and Brazilian population projections were analyzed for Brazil, five macroregions, and 27 federative units. Bayesian state-space models generated 100,000 trajectories per outcome. Continuous-change decomposition quantified demographic and epidemiological contributions. By 2030, incidence and deaths were forecast to reach 33.8 (28.6 to 39.7) per 100,000 population and 7,254 (5,994 to 8,820), representing changes of +4.9% (*−*2.7 to 13.2) and +28.3% (7.4 to 53.8) relative to 2015 (posterior medians; 95% uncertainty intervals). No simulated trajectory reached the applicable End TB target in any territory in 2030 or 2035. Over 2015–2030, changes in age composition contributed +5.6% (2.9 to 8.5) and +27.1% (25.5 to 28.9) of the 2015 incidence rate and death count, respectively. With age-specific rates fixed at 2023 levels, the demographic penalty (projected versus 2023 age structure) in 2030 was +2.6% (1.4 to 3.9) for incidence and +11.1% (10.9 to 11.3) for deaths. Even with age composition fixed at 2023, reaching the 2030 targets required uniform annual age-specific incidence and mortality rate reductions of 21.4% (21.3 to 21.6) and 30.8% (30.7 to 30.8), respectively. Brazil remains far from the End TB targets under the modeled trajectories. Population aging compounds this challenge, particularly for deaths, but substantial reductions in age-specific rates remain necessary even without further aging.

## 1. Introduction

Tuberculosis (TB) remains a major global public health challenge. In 2025, an estimated 10.6 million people developed TB and 1.13 million died, with progress still falling short of international milestones^1^. The World Health Organization’s End TB Strategy calls for reductions, relative to 2015, of 80% in the incidence rate and 90% in the number of deaths by 2030, and of 90% and 95%, respectively, by 2035^2^. Brazil’s national plan for 2021–2025 adopted the 2035 targets, expressing them as fewer than 10 cases per 100,000 population and fewer than 230 deaths per year^3^. All else being equal, population growth increases death counts but not the crude incidence rate, whereas population aging can affect both indicators.

When disease rates vary by age, changes in population composition can alter aggregate burden even if age-specific rates decline. The modeling that informed the international targets accounted for population growth but not for age structure^4^. Globally, adults aged 70 years or older accounted for 10.1% of incident TB cases but 24.5% of deaths in 2021; this age group also experienced the smallest estimated reduction in deaths between 2015 and 2020^5^. Forecasts for Taiwan suggest that demographic change, including population aging, may slow the decline in the TB incidence rate^6^.

Brazil provides a particularly relevant setting: the proportion of residents aged 60 years or older increased from 8.7% in 2000 to 15.6% in 2023^7^. A shift in the age distribution of TB was documented in Brazil more than two decades ago^8^. More recent evidence indicates stalled progress in Latin America and the Caribbean^9^ and substantial geographic heterogeneity in TB incidence among older Brazilians^10^. One Brazilian study decomposed historical pulmonary TB case counts and forecast age-standardized incidence through 2035^11^; another forecast pulmonary TB incidence and mortality through 2034^12^. However, to our knowledge, no Brazilian forecasting study has jointly examined both End TB indicators, quantified demographic contributions to their forecast trajectories, and estimated the reductions in age-specific rates required under alternative age structures.

We therefore examined TB incidence and mortality in Brazil, its five macroregions, and 27 federative units from 1990 to 2035. We aimed to forecast crude incidence rates and death counts, quantify demographic and age-specific rate contributions to their changes, assess progress relative to the End TB targets, and estimate the relative change in burden implied by projected changes in age composition at fixed rates (the demographic penalty) and the annual reductions in age-specific rates required to reach the 2030 targets under projected and fixed age structures.

## 2. Methods

### 2.1. Study design and data sources

We conducted a population-based forecasting study of tuberculosis (TB) incidence and mortality in Brazil, its five macroregions, and 27 federative units (26 states and the Federal District). Historical estimates covered 1990–2023 and forecasts 2024–2035 (primary horizon: 2030; extended horizon: 2035). Both sexes were combined across 20 age groups, from 0–4 years to 95 years or older. Age-specific incidence and mortality rates, counts, and uncertainty bounds came from the Global Burden of Disease Study 2023 (GBD 2023) Results Tool^13^. GBD cause 297 (tuberculosis) excludes separately estimated HIV-associated TB^9^.

Historical denominators came from a separate GBD 2023 population file^14^. Future populations applied relative changes from the Brazilian Institute of Geography and Statistics (IBGE) 2024 revision to the 2023 GBD population by age and federative unit^15^. The IBGE 90+ group was divided into ages 90–94 and 95+ using fixed, federative-unit-specific 2023 GBD proportions.

### 2.2. Outcomes

Primary outcomes were the crude TB incidence rate per 100,000 population and annual TB deaths, the End TB target indicators. Counts were calculated by multiplying age-specific rates by corresponding populations and dividing by 100,000. Counts and populations were aggregated before calculating crude incidence rates. No age-standardized rates were calculated.

### 2.3. Bayesian forecasting

We used Bayesian state-space models fitted separately for incidence and mortality in each federative unit. These models allow age-specific trends to change over time rather than follow a fixed trend. Log-rate slopes varied together across ages, more strongly between adjacent ages, and gradually approached age-specific long-term trends. GBD estimates entered the models with their reported uncertainty.

Uncertainty included temporal variation and persistent adjustments to rate levels derived from GBD uncertainty bounds and retained across years within each trajectory. Both outcomes included shared national and federative-unit-specific components of variation; for mortality, dependence between terminal states was calibrated against a model fitted to the national series. Incidence-only scenario assumptions reduced future variability and anchored slopes toward neighboring ages at 85+. Slopes at ages 0–4 and 5–9 were also anchored when the age- and federative-unit-specific median annual case count in 2015–2023 was below 100.

We generated 100,000 joint trajectories per outcome, preserving dependence across ages, years, and federative units. Each forecast continued from its corresponding historical trajectory. Regional and national estimates were obtained by aggregating matched trajectories. Incidence and mortality trajectories were generated separately and were not paired. Uncertainty intervals are conditional on the model, assumed geographic dependence, and demographic scenario; population uncertainty was not propagated (Supplementary File S1).

### 2.4. Demographic decomposition

We used the continuous-change method of Horiuchi et al.^16^ to quantify contributions from age composition, age-conditioned geography (the distribution of each age group across federative units), age-specific rates, and, for deaths only, population size. The geographic component applies only to aggregates and does not measure migration.

Annual changes were decomposed within trajectories, using modeled rather than published GBD point estimates for the historical period. Contributions were summed over 2015–2030, 2026– 2030, and 2026–2035 and expressed in absolute units or relative to the 2015 or 2026 baseline. Both windows starting in 2026 are entirely forecast. National and macroregional contributions were calculated directly, not by summing state-level contributions. Annual absolute contributions for 1990– 2035 were summarized by posterior means to preserve additivity. Contributions are mathematical, not causal.

### 2.5. Demographic penalty and End TB targets

We applied the WHO End TB Strategy reductions relative to 2015: 50%, 80%, and 90% for incidence rates and 75%, 90%, and 95% for death counts in 2025, 2030, and 2035, respectively^2^. Attainment in 2030 and 2035 was assessed against each trajectory’s own 2015 baseline.

To isolate the demographic penalty, we compared burdens calculated using 2023 age-specific rates under the projected 2030 age composition and the age composition fixed at 2023. In both scenarios, the geographic distribution (and, for deaths, total population size) was held at target-year levels, so that the contrast isolated age composition. Population size cancels from crude incidence. The penalty was expressed relative to the fixed-age scenario, as a percentage. For each scenario, we calculated the uniform annual reduction in age-specific rates required from 2023 to 2030 to reach the target. Historical annualized changes in aggregate burden were calculated within each trajectory for 2015–2023; positive values indicate increases. These aggregate changes provide a historical reference, not an equivalent measure of age-specific rate reductions.

### 2.6. Statistical analysis and reporting

We report posterior medians, 95% uncertainty intervals (UIs; 2.5th–97.5th percentiles), probabilities of decreasing burden, and Pr(>0) for the demographic penalty. Probabilities are fractions of simulated trajectories. Non-applicable components are distinguished from zero. Changes between years were calculated within each trajectory before summarization; component medians need not sum to the median total. Retrospective assessments fitted the models to historical series truncated at earlier years and compared their forecasts with subsequent GBD estimates (Supplementary File S1). Analyses were performed in MATLAB R2024a. Reporting followed GATHER principles^17^. Ethics review was not required because only previously aggregated, non-identifiable data were used (Resolution 674, Article 26, V)^18^.

## 3. Results

### 3.1. National trends and progress toward the End TB targets

Results are presented as posterior medians (95% uncertainty intervals), with probabilities expressed as fractions. Both the crude TB incidence rate and the number of deaths declined over much of the historical period, followed by an increase in the years preceding 2023 (Figure 1). From 2015 to 2023, incidence rose from 32.3 (27.7 to 37.2) to 34.9 (30.0 to 40.3) per 100,000 population, and deaths increased from 5,659 (5,263 to 6,062) to 7,233 (6,729 to 7,748). The corresponding historical annualized changes were +1.0% (0.9 to 1.1) and +3.1% (3.0 to 3.2), respectively (Table 1; Supplementary Tables S4.1 and S4.4).

**Figure 1.**
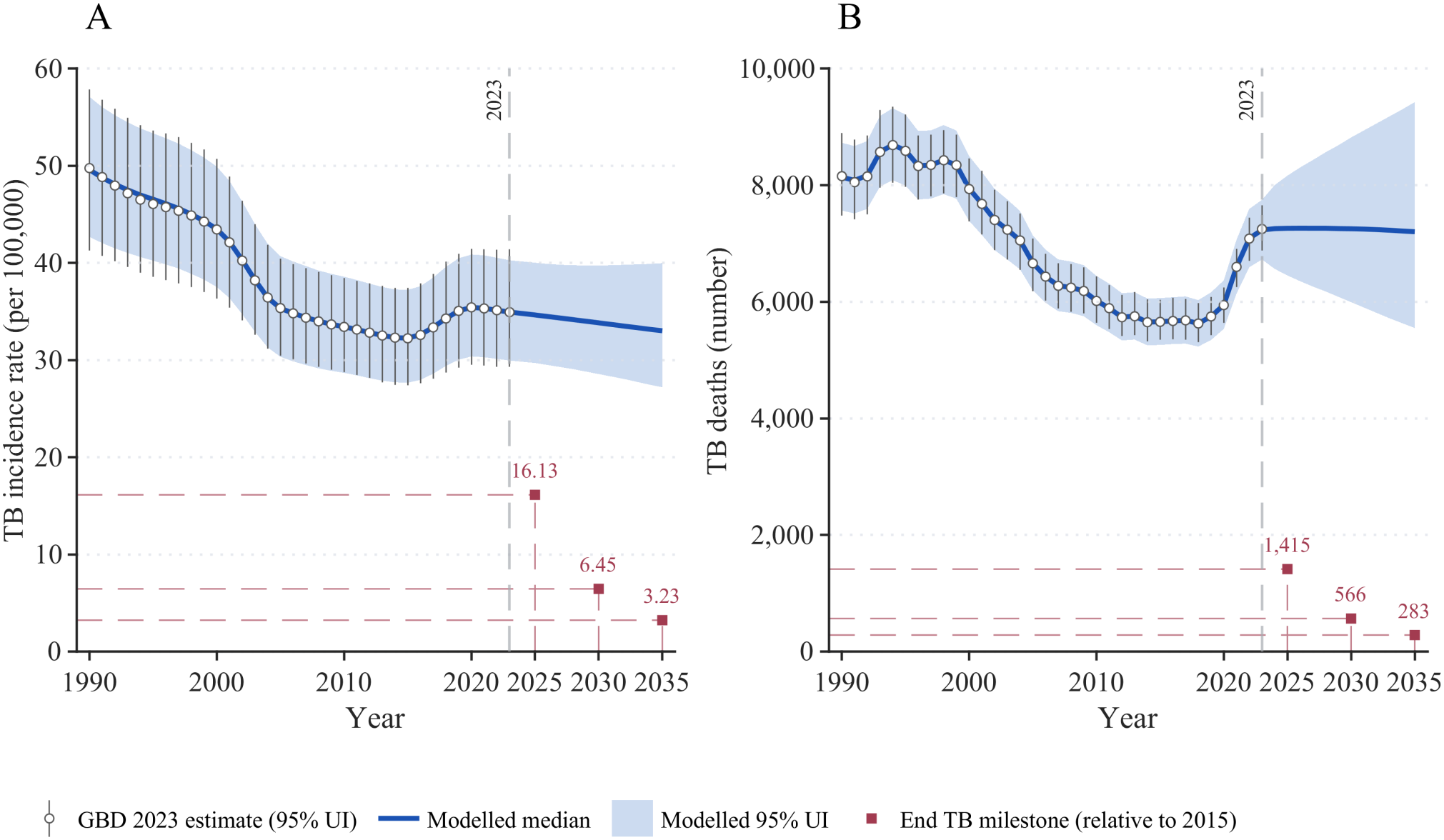
Historical estimates and forecasts of tuberculosis incidence and deaths in Brazil, 1990–2035, and End TB Strategy benchmarks. (A) Crude incidence rate per 100,000 population. (B) Annual death count. Open circles and vertical bars indicate GBD 2023 estimates and their 95% uncertainty intervals (UIs); blue lines and shaded bands indicate modeled medians and 95% UIs, respectively. The vertical dashed line marks the end of the historical period (2023); forecasts cover 2024–2035. Red squares and dashed guides indicate the 2025, 2030, and 2035 benchmarks, calculated by applying the WHO reductions (50%, 80%, and 90% for incidence rates; 75%, 90%, and 95% for deaths) to the modeled median in 2015. These illustrative benchmarks differ from the trajectory-specific targets used to assess attainment. TB excludes separately estimated HIV-associated TB; comparisons with all-form targets are partial.

**Table 1.** Forecast tuberculosis burden in 2030, historical trends, and annual reductions required to reach the End TB targets in Brazil and its five macroregions.

|  |  |  |  | Required annual reduction 2023–2030 (%) |  |  |  |
| **Location** | **2030 burden median (95% UI)** | **Pr(2030 < 2015)** | **Historical change 2015–2023 (%/year)** | **Projected age structure** | **Age structure fixed at 2023** | **Change 2026–2030 (% of 2026 level; 95% UI)** | **Pr(2030 < 2026)** |
|---|---|---|---|---|---|---|---|
| **A) Crude TB incidence rate (per 100,000 population)** |  |  |  |  |  |  |  |
| Brazil | 33.8 (28.6 to 39.7) | 0.107 | +1.0 | 21.7 | 21.4 | −1.9 (−6.8 to +3.4) | 0.763 |
| North | 51.7 (42.7 to 62.2) | <0.001 | +2.6 | 23.4 | 22.9 | +1.9 (−5.5 to +10.2) | 0.313 |
| Northeast | 33.3 (28.1 to 39.3) | 0.295 | +1.1 | 21.9 | 21.5 | −3.5 (−9.1 to +2.7) | 0.873 |
| Southeast | 34.8 (29.0 to 41.6) | 0.305 | +0.6 | 21.3 | 21.1 | −1.5 (−8.2 to +6.0) | 0.658 |
| South | 26.1 (21.5 to 31.6) | 0.740 | +0.2 | 20.9 | 20.7 | −3.6 (−10.5 to +4.2) | 0.827 |
| Central-West | 25.3 (20.6 to 31.0) | 0.029 | +2.2 | 22.9 | 22.6 | −2.9 (−11.3 to +7.1) | 0.734 |
| **B) TB deaths (number)** |  |  |  |  |  |  |  |
| Brazil | 7,254 (5,994 to 8,820) | 0.003 | +3.1 | 31.8 | 30.8 | −0.1 (−11.3 to +12.7) | 0.506 |
| North | 811 (651 to 1,016) | <0.001 | +4.3 | 33.3 | 32.0 | +5.3 (−8.3 to +21.1) | 0.235 |
| Northeast | 2,287 (1,878 to 2,792) | 0.037 | +2.0 | 31.0 | 29.8 | −0.2 (−11.6 to +12.9) | 0.510 |
| Southeast | 2,994 (2,347 to 3,842) | 0.024 | +3.3 | 31.7 | 30.8 | −2.0 (−16.6 to +15.7) | 0.596 |
| South | 748 (581 to 968) | 0.005 | +4.1 | 32.5 | 31.5 | −0.6 (−15.8 to +17.7) | 0.526 |
| Central-West | 398 (311 to 512) | <0.001 | +4.6 | 33.4 | 32.3 | +2.9 (−12.0 to +20.8) | 0.359 |

Note: Estimates are posterior medians (95% UI) based on 100,000 draws. Required reduction represents the average uniform annual decline in age-specific rates between 2023 and 2030 needed to reach the 2030 End TB target (80% lower incidence rate and 90% fewer deaths than the modeled 2015 level), assuming either the projected 2030 age structure or an age structure fixed at 2023. Historical change represents the average annual change in the modeled burden from 2015 to 2023; positive values indicate increases. Changes for 2026–2030 are expressed as percentages of the 2026 level and are entirely forecast, as GBD estimates end in 2023. Probabilities represent posterior probabilities of a lower outcome in the indicated comparison and do not represent probabilities of achieving the End TB targets. End TB targets use each trajectory’s own 2015 baseline. TB excludes separately estimated HIV-associated TB; comparisons with all-form targets are partial.
Abbreviations: UI, uncertainty interval; Pr, posterior probability.

By 2030, incidence was forecast to reach 33.8 (28.6 to 39.7) per 100,000 and deaths 7,254 (5,994 to 8,820), compared with End TB benchmarks of 6.45 per 100,000 and 566 deaths. Relative to 2015, these forecasts represented changes of +4.9% (*−*2.7 to 13.2) and +28.3% (7.4 to 53.8), with probabilities of decline of 0.107 and 0.003, respectively. By 2035, incidence and deaths were forecast at 33.0 (27.2 to 40.0) per 100,000 and 7,203 (5,548 to 9,426), corresponding to changes of +2.4% (*−*9.5 to 16.4) and +27.4% (*−*0.9 to 64.9) relative to 2015, with probabilities of decline of 0.355 and 0.030. No simulated trajectory reached the applicable End TB target in any of the 33 territories at either horizon for either outcome (Supplementary Table S4.1).

### 3.2. Demographic and epidemiological contributions

Between 2015 and 2030, changes in age composition contributed +5.6% (2.9 to 8.5) of the initial incidence rate and +27.1% (25.5 to 28.9) of the initial number of deaths, the latter corresponding to an increase of 1,533 (1,390 to 1,688) in the annual death count. Population size contributed +6.9% (6.6 to 7.3) to deaths. Age-conditioned geography contributed relatively little to either outcome (*−*0.3% and *−*0.7%, respectively). The contributions of age-specific rates were *−*0.5% (*−*8.4 to 8.2) for incidence and *−*5.0% (*−*24.5 to 18.9) for deaths, the latter corresponding to *−*282 (*−*1,390 to 1,071) in the annual death count. Thus, neither outcome showed a clear negative contribution from changes in age-specific rates over this period (Figure 2A; Supplementary Tables S4.2–S4.3).

**Figure 2.**
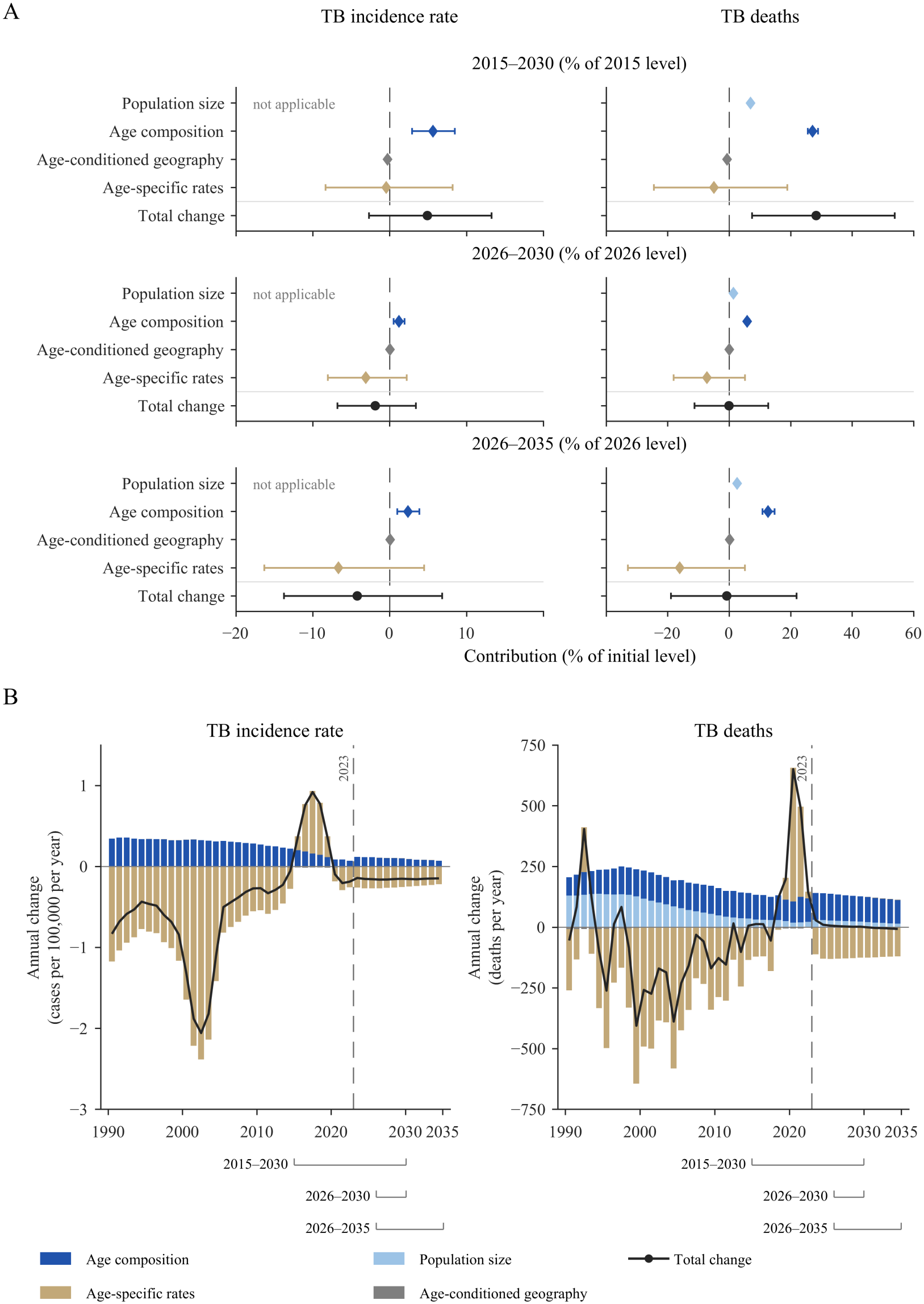
Demographic and epidemiological contributions to changes in tuberculosis incidence and deaths in Brazil, 1990–2035. (A) Cumulative contributions for 2015–2030, 2026–2030, and 2026–2035, expressed as percentages of the initial modeled burden in each trajectory. Diamonds and circles indicate posterior medians of individual contributions and total changes, respectively; horizontal bars indicate 95% UIs. Component medians need not sum to the median total. (B) Annual absolute contributions, summarized by posterior means: incidence-rate changes per 100,000 population per year and changes in annual death counts. Stacked bars show individual components and black lines show total changes. The vertical dashed lines mark 2023; the windows starting in 2026 are entirely forecast. Age-conditioned geography denotes the distribution of each age group across federative units; population size is not applicable to crude incidence. Contributions are mathematical, not causal. TB excludes separately estimated HIV-associated TB.

During the forecast-only period 2026–2030, age composition contributed +1.2% (0.5 to 1.9) to incidence and +5.8% (5.2 to 6.5) to deaths, whereas age-specific rates contributed *−*3.1% (*−*8.1 to 2.2) and *−* 7.3% (*−*18.1 to 5.1), respectively. For the annual death count, these contributions corresponded to +422 (352 to 507) and *−*527 (*−*1,304 to 382), respectively. Population size contributed +1.3% (1.3 to 1.4) to deaths. Total changes were *−*1.9% (*−*6.8 to 3.4) and *−*0.1% (*−*11.3 to 12.7), with probabilities of decline of 0.763 and 0.506. By 2035, relative to 2026, age composition contributed +2.4% (1.0 to 3.9) to incidence and +12.6% (10.8 to 14.7) to deaths, while the corresponding rate contributions were *−*6.7% (*−*16.3 to 4.5) and *−*16.1% (*−*33.0 to 5.1). The corresponding absolute contributions to the annual death count were +915 (736 to 1,143) for age composition and *−*1,167 (*−*2,380 to 381) for age-specific rates (Supplementary Table S4.3). Population size contributed +2.5% (2.3 to 2.8) to deaths. Total changes were *−*4.2% (*−*13.8 to 6.8) and *−*0.8% (*−*19.0 to 21.9), respectively. The annual mean contributions of age composition were positive throughout the 1990–2035 series for both outcomes, whereas changes in age-specific rates accounted for the overall declines before the mid-2010s (Figure 2B).

### 3.3. Demographic penalty and required reductions

With age-specific rates held at 2023 levels, the counterfactual 2030 incidence rate was 35.9 (30.9 to 41.2) per 100,000 under the projected age structure versus 35.0 (30.0 to 40.3) under the fixed age structure. The corresponding death counts were 8,238 (7,656 to 8,832) and 7,415 (6,897 to 7,944). The demographic penalty was +2.6% (1.4 to 3.9) for incidence and +11.1% (10.9 to 11.3) for deaths (Supplementary Table S4.4). Unlike the decomposition, which accumulated changes from 2015 to 2030 as rates evolved, this contrast isolated the change in age composition from 2023 to 2030 at fixed rates.

Reaching the 2030 End TB targets under the projected age structure required uniform annual reductions in age-specific incidence and mortality rates of 21.7% (21.6 to 21.9) and 31.8% (31.7 to 31.9), respectively, from 2023 onward. Even with age composition fixed at 2023, the required reductions remained large, at 21.4% (21.3 to 21.6) and 30.8% (30.7 to 30.8). These reductions contrast with the historical increases in aggregate burden during 2015–2023 (Table 1).

### 3.4. Geographic heterogeneity

Relative to 2015, the North was forecast to experience changes of +26.3% (13.2 to 41.5) in incidence and +54.0% (26.4 to 88.6) in deaths by 2030. Its increase in incidence reflected positive contributions from age-specific rates of +13.9% (0.5 to 29.5) and age composition of +10.3% (7.0 to 13.8). In contrast, the South showed a negative median change in incidence of *−*3.7% (*−*14.0 to 8.2), but an increase in deaths of +36.9% (8.2 to 74.2). Changes in age composition and population size contributed +27.1% (25.2 to 29.4) and +12.1% (11.4 to 12.9), respectively, to this increase, whereas the contribution of age-specific mortality rates was uncertain at +1.2% (*−*25.7 to 36.4) (Supplementary Tables S4.1–S4.3).

The demographic penalty was positive at the median in every federative unit (Figure 3). For incidence, median penalties ranged from +1.5% (0.1 to 2.9) in Santa Catarina to +6.0% (4.4 to 7.6) in Acre; for deaths, they ranged from +8.9% (8.5 to 9.2) in Rio de Janeiro to +17.7% (17.0 to 18.3) in the Federal District (Supplementary Table S4.4). The probability of a positive penalty was at least 0.981 for incidence and greater than 0.999 for deaths in every federative unit (Figure 3).

**Figure 3.**
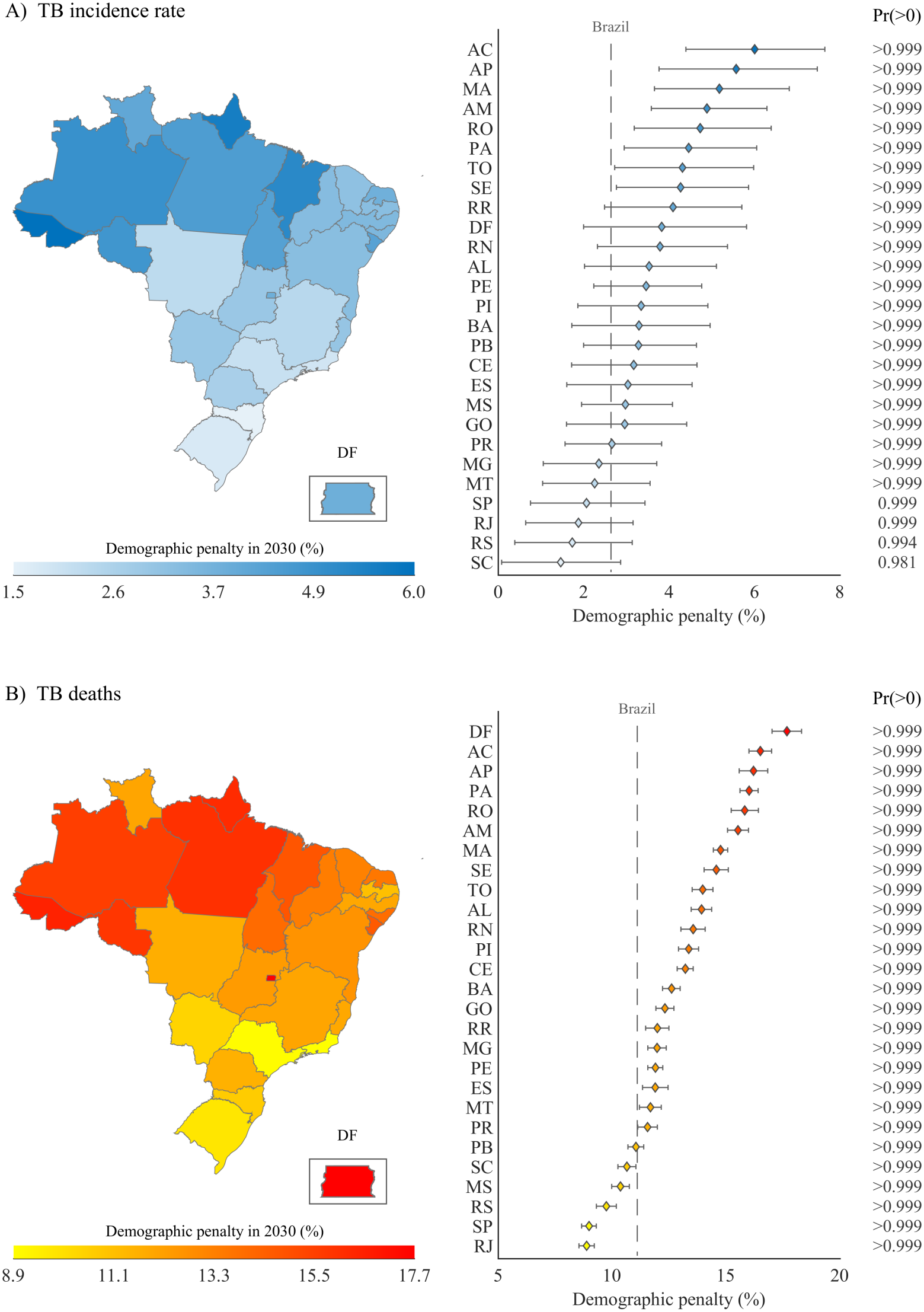
Demographic penalty for tuberculosis incidence and deaths in 2030 across the 27 Brazilian federative units. (A) Crude incidence rate. (B) Annual death count. The demographic penalty is the percentage difference in counterfactual burden under projected 2030 age composition relative to age composition fixed at 2023, holding age-specific rates at 2023 levels and age-conditioned geography and (for deaths) population size at 2030 levels in both scenarios. Maps show posterior medians; diamonds and horizontal bars show medians and 95% UIs, ordered by median penalty within each outcome. Ordering is descriptive. Vertical dashed lines indicate the national median penalty; Pr(>0) is the fraction of simulated trajectories with a positive penalty. The Federal District (DF) is also displayed in an inset. Color scales differ between outcomes. These counterfactuals are not forecasts. TB excludes separately estimated HIV-associated TB.

## 4. Discussion

Our findings indicate that Brazil remains far from the reductions in TB incidence and deaths envisaged by the End TB Strategy under the epidemiological trajectories modeled here. Neither indicator showed a clearly negative contribution from changes in age-specific rates over 2015–2030. Population aging adds to this challenge, particularly for deaths, but substantial reductions in age-specific rates would be needed even without further changes in age composition. This interpretation is consistent with the stalled progress reported for Latin America and the Caribbean^9^ and the unfavorable forecasts of pulmonary TB incidence in Brazil^11^.

Changes in age composition made a larger relative contribution to deaths than to incidence, both in the decomposition and in the fixed-rate counterfactual comparison. The latter yielded a demographic penalty of +11.1% (10.9 to 11.3) for deaths versus +2.6% (1.4 to 3.9) for incidence in 2030. This pattern is consistent with the greater concentration of TB deaths than incident cases at older ages globally^5^. Although population size affects death counts but not the crude incidence rate when other factors are held constant, both indicators are sensitive to age composition. Forecasts for Taiwan likewise suggested that demographic change could slow the decline in TB incidence rates^6^. A Brazilian forecast of pulmonary TB through 2034 also found substantial positive population contributions to changes in death counts in both sexes, but its population component combined population size and age structure^12^. Our analysis distinguishes these demographic components.

The required reductions under alternative age structures help put the demographic penalty into perspective. Even with age composition fixed at 2023, the median annual reductions required in age-specific incidence and mortality rates to reach the 2030 End TB targets were 21.4% (21.3 to 21.6) and 30.8% (30.7 to 30.8), respectively, compared with 21.7% (21.6 to 21.9) and 31.8% (31.7 to 31.9) under projected age composition. In Brazil, the 2021 national plan replaced the mortality rate target with a death count to align monitoring with the international strategy^3^, and the Ministry later announced 2030 as the horizon for fewer than 10 cases per 100,000 population and fewer than 230 deaths annually^19^. Monitoring age-specific and age-standardized rates alongside these indicators could help distinguish epidemiological progress from demographic change without altering the targets themselves. Over 2026–2035, median contributions of age composition remained positive, whereas those of age-specific rates were negative with uncertainty intervals spanning zero, underscoring the relevance of demographic monitoring beyond 2030. The demographic penalty should inform planning rather than justify less ambitious TB control.

Brazilian notification data show more frequent death during treatment among older patients and associations between unfavorable outcomes and comorbidities^20^. Among notified older adults, death from TB was associated with advanced age and the absence of sputum smear microscopy^21^. These observations suggest that services could prioritize bacteriological diagnosis in older adults and integrate TB follow-up with chronic disease care.

Territorial priorities may also need to differ. Over 2015–2030, age-specific incidence rates in the North made a positive contribution alongside age composition, whereas in the South, demographic contributions to deaths were positive and the contribution of age-specific mortality rates was uncertain. Regional disparities in TB incidence among older adults have previously been documented^10^. Bayesian evidence synthesis has also identified subnational variation in estimated TB incidence in Brazil and Bangladesh^22,23^. Spatial analysis of TB notifications in Albania likewise revealed persistent geographic disparities^24^. An ecological analysis across Brazilian states also associated excess notifications during 2015–2019, concentrated among young men, with increases in the proportion of cases among incarcerated people and in unemployment^25^. Attention to aging should therefore complement, not displace, action on other determinants of TB.

This study examined both End TB Strategy target indicators across all 27 Brazilian federative units and at macroregional and national levels. The 100,000 trajectories generated per outcome preserved dependence across ages, years, and federative units, allowing uncertainty to be propagated through geographic aggregation. Demographic decomposition and counterfactual calculations were performed within individual trajectories.

### 4.1. Study limitations

GBD estimates are modeled rather than directly observed, and the historical series includes 2020– 2023, for which GBD did not use a distinct estimation framework for the COVID-19 pandemic^9^. The exclusion of separately estimated HIV-associated TB makes comparisons with the End TB targets partial. Forecasts are conditional on historical dynamics and model assumptions and do not explicitly simulate interventions. Coverage of 95% predictive intervals in retrospective assessments was below nominal for national incidence and, at the most recent origin, for aggregate mortality (Supplementary File S1). Decomposition contributions are mathematical rather than causal, and the fixed-rate counterfactuals are not epidemiological forecasts. The required reductions in age-specific rates provide quantitative benchmarks rather than estimates of intervention effectiveness.

## 5. Conclusions

Under the modeled trajectories, Brazil remains far from reaching the End TB incidence and death targets by 2030 and 2035. Population aging adds to this challenge, with a greater relative demographic penalty for deaths than for incidence. However, substantial reductions in age-specific rates would be required even if age composition remained unchanged. Monitoring age-specific and age-standardized rates alongside the official indicators could help distinguish epidemiological progress from demographic change. TB control may need to be age-responsive and territorially differentiated, while accelerating reductions in age-specific rates across all ages.

## Supporting information

GATHER_Checklist

Supplementary_File_S2_Incidence_Atlas

Supplementary_File_S3_Mortality_Atlas

Supplementary_File_S4_Epidemiological_Tables

## CRediT authorship contribution statement

APFS: Conceptualization, Data curation, Interpretation of results, Writing – original draft, Writing – review & editing. VSC: Conceptualization, Interpretation of results, Writing – original draft, Writing – review & editing. JAL: Methodology, Interpretation of results, Writing – original draft, Writing – review & editing. TAC: Conceptualization, Methodology (study design), Formal analysis (statistical analysis and predictive modeling), Software, Interpretation of results, Visualization, Supervision, Writing – original draft, Writing – review & editing. All authors approved the final version of the manuscript and agreed to be accountable for all aspects of the work, ensuring its accuracy and integrity.

## Acknowledgements

The authors acknowledge the Coordination for the Improvement of Higher Education Personnel (CAPES), the National Council for Scientific and Technological Development (CNPq), and the Foundation for Research and Innovation Support of the State of Santa Catarina (FAPESC) for their general support of postgraduate education and research in Brazil.

## Data Availability

The input data are publicly available. Historical TB incidence and mortality estimates were obtained from the GBD 2023 Results Tool of the Institute for Health Metrics and Evaluation^13^. Population projections were obtained from the Brazilian Institute of Geography and Statistics^15^. Only aggregated, non-identifiable data were used. Study results are provided in the main manuscript and Supplementary Files S2–S4. The MATLAB source code used in this study is available from the corresponding author upon reasonable request.

## Ethics Statement

Ethics review was not required because only previously aggregated, non-identifiable data were used (Resolution 674, Article 26, V)^18^.

## Declaration of AI use

During the preparation of this manuscript, the authors used generative AI tools to assist with language refinement and editorial consistency checks. The authors reviewed and edited the resulting content and take full responsibility for the final manuscript.

## Supplementary file descriptions

Supplementary File S1. Supplementary Methods. Detailed data sources, population harmonization, Bayesian state-space specifications, construction of incidence and mortality measures, continuous-change decomposition, demographic penalty and End TB target calculations, retrospective model assessments, and uncertainty and reporting considerations.

Supplementary File S2. Incidence atlas. Modeled historical estimates (1990–2023) and forecasts (2024–2035) of age-specific TB incidence rates, incident case counts, and crude incidence rates for Brazil, five macroregions, and 27 federative units.

Supplementary File S3. Mortality atlas. Modeled historical estimates (1990–2023) and forecasts (2024–2035) of age-specific TB mortality rates, death counts, and crude mortality rates for Brazil, five macroregions, and 27 federative units.

Supplementary File S4. Epidemiological tables: tuberculosis burden, demographic decomposition, and progress toward the End TB Strategy targets, 2015–2035. Supplementary Table S4.1: modeled levels, forecasts, paired changes, and probabilities of decreasing burden. Supplementary Tables S4.2 and S4.3: absolute and relative decomposition of incidence-rate and death-count changes, respectively, over 2015–2030, 2026–2030, and 2026–2035. Supplementary Table S4.4: counterfactual demographic penalties, historical annualized changes, and annual rate reductions required to reach the 2030 targets. Results are provided for Brazil, five macroregions, and 27 federative units.

