## Supplementary material for "Population aging and progress toward the End TB Strategy targets in Brazil, 1990–2035": GATHER_Checklist

### GATHER reporting checklist

Page numbers refer to the preprint manuscript or the named supplementary file.

| No. | Reporting criterion | Location and notes |
| --- | --- | --- |
| **Objectives and funding** | | |
| 1 | Indicators, population, and study period | Methods §§2.1–2.2, p. 2. Supplement S1, §S1.1, p. 1. The study specifies both sexes combined, 20 age groups, 33 territories, and the historical and forecast periods. |
| 2 | Funding sources | Funding Declaration, p. 9. The study received no specific funding. |
| **Data inputs** | | |
| 3 | Identification and access | Methods §2.1, p. 2. Data Availability, p. 9. Supplement S1, §S1.1, p. 1 and references, p. 5. |
| 4 | Eligibility and exclusions | Methods §2.1, p. 2. Supplement S1, §S1.1, p. 1. The GBD cause definition excludes separately estimated HIV-associated TB. |
| 5 | Source characteristics | Methods §2.1, p. 2. Supplement S1, §S1.1, p. 1 and references, p. 5. Source publications describe the upstream methods for these aggregate estimates. |
| 6 | Potential biases in inputs | Study limitations §4.1, p. 8. The text discusses limitations inherited from GBD and the possible influence of pandemic-related disruptions on forecast trends. |
| 7 | Additional inputs and sources | Methods §§2.1 and 2.5, pp. 2–3. Supplement S1, §§S1.1 and S1.5, pp. 1 and 4. GBD and IBGE supply population inputs, and WHO supplies End TB benchmarks. |
| 8 | Reusable input files and metadata | Partially reported. Methods §2.1, p. 2, and Data Availability, p. 9, identify public sources. The preprint materials do not include the exact analytic inputs with metadata in reusable tabular files. |

| No. | Reporting criterion | Location and notes |
| --- | --- | --- |
| **Data analysis** | | |
| 9 | Overview of the analysis | Methods §§2.1–2.6, pp. 2–3. |
| 10 | Analytic steps and equations | Methods §§2.1–2.6, pp. 2–3. Supplement S1, §§S1.1–S1.5, pp. 1–4, including equations (S1.1)–(S1.3). |
| 11 | Evaluation and selection of candidate models | Partially reported. Methods §§2.3 and 2.6, pp. 2–3, and Supplement S1, §§S1.2 and S1.6, pp. 1–3 and 4–5, describe the final model and retrospective assessment. Candidate comparisons and the selection rationale are not reported there. |
| 12 | Performance and sensitivity results | Methods §2.6, p. 3, and Supplement S1, §S1.6, pp. 4–5, report retrospective coverage. Results §3.3, p. 4, and Table S4.4 (pp. 30–33) compare age-structure scenarios. |
| 13 | Uncertainty methods and coverage | Methods §§2.3 and 2.6, pp. 2–3. Supplement S1, §§S1.2.2 and S1.7, pp. 2 and 5. Population uncertainty was not propagated. |
| 14 | Access to analytic code | Data Availability, p. 9. MATLAB source code is available from the corresponding author upon reasonable request. |
| **Results and discussion** | | |
| 15 | Reusable files of estimates | Partially reported. Results are presented in §§3.1–3.4, pp. 3–6, Table 1, and Supplements S2–S4. The atlas and supplementary estimates are supplied as PDFs. Separate reusable tabular files were not included in the assessed set. |
| 16 | Quantified uncertainty | Results §§3.1–3.4, pp. 3–6, Figures 1–3, Table 1, and Supplements S2–S4 report 95% uncertainty intervals for the relevant estimates. |
| 17 | Interpretation in light of prior evidence | Discussion §4, pp. 6–8. This study presents forecasts and demographic analyses based on GBD 2023. |
| 18 | Limitations of estimates | Study limitations §4.1, p. 8. Supplement S1, §S1.7, p. 5. |

Checklist criteria adapted from Stevens et al. The GATHER statement. Lancet. 2016. doi:10.1016/S0140-6736(16)30388-9.
