## Supplementary_File_S1_Methods for "Population aging and progress toward the End TB Strategy targets in Brazil, 1990–2035"

Supplementary Methods

Methods for analyses of tuberculosis (TB) incidence and mortality in Brazil, its five macroregions, and 27 federative units. Historical estimates cover 1990–2023, Bayesian forecasts extend to 2035, and 2030 is the primary assessment horizon. Both sexes are combined.

### S1.1 Study design and data sources

This study examined tuberculosis (TB) incidence and mortality in Brazil, its five macroregions, and 27 federative units (UFs). The analytical population comprised both sexes combined and 20 age groups, from 0–4 years to 95 years or older. Historical estimates covered 1990–2023, and Bayesian forecasts covered 2024–2035. The primary assessment horizon was 2030; 2035 was retained as an extended horizon.

Age-specific TB incidence rates, mortality rates, and corresponding counts were obtained from the Global Burden of Disease Study 2023 (GBD 2023) Results Tool. The analytical extraction used GBD cause 297, “Tuberculosis”. In the GBD framework, HIV-associated TB is estimated separately from TB among people without HIV; accordingly, the study series represents the non-HIV-associated TB component rather than all-form TB [1]. The estimates are modelled health estimates and should not be interpreted as direct counts from Brazil’s notification or mortality information systems.

Population denominators were harmonised using the GBD 2023 population level in 2023 as the epidemiological anchor and the relative age- and UF-specific population changes from the Brazilian Institute of Geography and Statistics (IBGE) Population Projections, 2024 revision [2,3]. For each UF and age group, the 2023 GBD population was multiplied by the corresponding IBGE population ratio between year $t$ and 2023. Thus, the initial population scale was retained from GBD, whereas the subsequent demographic growth profile followed IBGE. The 95+ share within the open-ended 90+ population was held at its UF-specific 2023 GBD proportion when the 90+ group was divided into 90–94 and 95+. Brazil was calculated as the sum of its 27 UFs; macroregions were likewise obtained by summing their constituent UFs. Population trajectories were deterministic inputs: uncertainty in the population forecasts was not propagated into the epidemiological posterior.

### S1.2 Bayesian forecasting model

#### S1.2.1 State-space specification and posterior inference

Incidence and mortality were modelled separately. For each outcome, the 20 age-specific rates were modelled on the natural-log scale within each UF using a Bayesian multivariate state-space model. The observation equation linked the log GBD rate to a latent log-rate level. The level evolved through an age-specific slope, while the slope was partially persistent and reverted towards an age-specific long-run drift. Cross-age dependence was represented through a structured innovation covariance:

$$
\begin{aligned}
y_{u,a,t} &= \ell_{u,a,t} + \varepsilon_{u,a,t}, & \varepsilon_{u,a,t} &\sim N(0, v_{u,a,t}), \\
\ell_{u,a,t} &= \ell_{u,a,t-1} + \beta_{u,a,t-1}, \\
\beta_{u,a,t} &= \phi_u \beta_{u,a,t-1} + (1 - \phi_u)\mu_{u,a} + \eta_{u,a,t}, \\
\boldsymbol{\eta}_{u,t} &\sim N_{20}\left(\mathbf{0}, \sigma_{\beta,u}^2 W_u R_u W_u\right), & (R_u)_{aa'} &= \rho_{c,u} + (1 - \rho_{c,u})\rho_{d,u}^{|a-a'|}, \\
\boldsymbol{\mu}_u &\sim N_{20}\left(\mathbf{0}, \tau_\mu^2 R_u\right), & (W_u)_{aa} &= b_{u,a}^{\gamma_u}.
\end{aligned}
\tag{S1.1}
$$

Here, $u$ indexes UFs, $a$ indexes age groups, and $t$ indexes years. The parameter $\phi_u$ controls persistence in the slope; $\rho_{c,u}$ and $\rho_{d,u}$ determine the common and distance-decaying components of cross-age correlation. The age-specific base weights $b_{u,a}$ were derived from the historical roughness of the log-rate series and normalised across age groups; the exponent $\gamma_u$ controlled the strength of age-specific scaling. The long-run drift vector $\boldsymbol{\mu}_u$ was treated as time-invariant.

The observation variance included a fixed baseline standard deviation of 0.010 and an additional term when the GBD log-scale uncertainty for an age–UF–year cell exceeded its age-specific reference width. The reference width was determined from the 2000–2017 training period, restricted to years available at each retrospective origin. The GBD lower and upper uncertainty bounds were transformed to the log scale before this comparison. The initial level and slope standard deviations were 0.50 and 0.08, respectively.

The prior distributions were a half-normal distribution with scale 0.030 for $\sigma_{\beta,u}$; Beta(1, 3) for $\rho_{c,u}$; Beta(2, 2) for $\rho_{d,u}$, $\phi_u$, and $\gamma_u$; and a zero-centred multivariate normal distribution with covariance $0.030^2 R_u$ for $\boldsymbol{\mu}_u$.

Posterior inference used Markov chain Monte Carlo (MCMC). Convergence was assessed using split-$\hat{R}$ and effective sample size (ESS), with thresholds of $\hat{R} < 1.05$ and ESS$\geq 200$. For incidence fits at the 2023 forecast origin, all 27 UF fits and 135 parameter-level diagnostics met these criteria. For mortality, all 405 parameter-level diagnostics across the 81 fits (27 UFs $\times$ fitting origins 2011, 2016, and 2023; five parameter-level diagnostics per fit) met the same thresholds. Three mortality fits were rerun with longer independent chains; the replacement chains superseded, rather than being appended to, the original chains.

For each posterior parameter draw, historical latent states were sampled jointly using forward-filtering backward-sampling (FFBS), conditional on the fitted state-space model [4]. Forecasts were then propagated from the terminal state of that same draw, preserving continuity between the historical latent trajectory and the forecast period. Each outcome was represented by 100,000 joint trajectories, constructed from 2,000 parameter groups and 50 conditional paths per group. Incidence and mortality posterior trajectories were generated separately and were not paired draw by draw.

#### S1.2.2 Uncertainty and geographic dependence

Two uncertainty components were retained. The first arose from the state-space model and represented temporal and cross-age variation in the latent rates. The second was a persistent level offset, sampled once for each age–UF trajectory and retained across years. Its lower- and upper-side scales were derived separately from the 25th percentile of the corresponding GBD uncertainty deviations over 2000–2017. This construction preserved asymmetry between the lower and upper sides of the published GBD uncertainty intervals.

For incidence, the effective within-UF age correlation of the persistent offset was calibrated by matching the uncertainty width implied by the age-specific incident-case intervals to the published all-age uncertainty width. The calibration used 2000–2017 data, first taking the median across years within each UF and then the median across the 27 UFs; the resulting coefficient was approximately 0.0332. Persistent level offsets also included shared and UF-specific components, preserving dependence across UFs. Geographic dependence in the dynamic innovations and terminal states was represented by a national common factor with UF-specific signed loadings, together with UF-specific innovations. The loadings were estimated from standardised smoothed innovations using a circular three-year block bootstrap of the available training period. Regional and national trajectories were obtained by aggregating the same joint UF draws.

For mortality, dynamic innovations combined shared and UF-specific components. Dependence among terminal states was calibrated by comparing the variance of the aggregated national trajectory with that of a national benchmark model fitted directly to the national training series. The calibration used only data available up to the relevant training origin and age-specific death shares at that origin. Persistent level offsets also contained shared and UF-specific components, with a within-UF age correlation of 0.70. Regional and national mortality trajectories were formed by aggregating matched UF draws rather than by aggregating marginal quantiles.

#### S1.2.3 Incidence-only forecast scenario assumptions

Additional age-specific assumptions were applied only to future incidence forecasts. They were scenario assumptions, not estimated parameters, and were not applied to mortality. The innovation multipliers were 1.00 for ages 0–84, 0.75 for ages 85–89, 0.50 for ages 90–94, and 0.25 for ages 95+. These multipliers scaled future innovation standard deviations; they did not truncate forecast values or uncertainty intervals.

A slope-anchoring weight $\kappa$ was also applied to the oldest age groups. The weights were 0.25, 0.55, and 0.80 for ages 85–89, 90–94, and 95+, respectively. The reference slope for ages 85–89 was the mean of the 75–79 and 80–84 slopes; the reference slope for ages 90–94 and 95+ was the mean of the 80–84 and 85–89 slopes. For ages 0–4 and 5–9, $\kappa = 0.45$ only when the UF-specific median annual incident-case count for that age group during 2015–2023 was below 100; otherwise, $\kappa = 0$. The paediatric reference slope was that of ages 10–14.

The anchoring did not change the historical fit or the 2024 forecast level; it first affected the slope used to generate the 2025 level. The final forecast transition did not apply a separate 90+ closure operation or an additional innovation-scale cap beyond the age-specific multipliers described above. No post hoc clipping of forecast quantiles was applied.

### S1.3 Construction of incidence and mortality measures

For each posterior trajectory, age-specific incidence and mortality rates were converted to counts by multiplying rates per 100,000 by the corresponding age-specific population and dividing by 100,000. Incidence counts were summed over ages and UFs, and the crude incidence rate was calculated by dividing the total incident cases by the corresponding total population. Mortality counts were calculated analogously and summed over ages and UFs. Brazil and macroregional totals were calculated within each joint trajectory before posterior summaries were obtained; marginal UF quantiles were never summed to construct aggregate uncertainty intervals. No age-standardised rates were calculated.

For an area $A$, let $I_{A,t}^{(r)}$ denote incident cases, $D_{A,t}^{(r)}$ deaths, and $P_{A,t}$ the deterministic population input shared by all posterior trajectories. The burden measure used in the target and demographic analyses was the crude incidence rate for incidence and the number of deaths for mortality. The demographic penalty compared a scenario using the forecast age composition with a counterfactual holding the 2023 age composition fixed. In both scenarios, the geographic distribution was held at target-year levels; for mortality, total population size was also held at the target-year level. Thus, the contrast isolated the effect of age composition. For incidence, the crude-rate formulation did not include a separate population-size component.

$$
\begin{aligned}
I_{A,t}^{(r)} &= \frac{1}{10^5} \sum_{u \in A} \sum_{a} P_{u,a,t} r_{u,a,t}^{I,(r)}, \\
D_{A,t}^{(r)} &= \frac{1}{10^5} \sum_{u \in A} \sum_{a} P_{u,a,t} r_{u,a,t}^{D,(r)}, \\
R_{A,t}^{I,(r)} &= 10^5 \frac{I_{A,t}^{(r)}}{\sum_{u \in A} \sum_{a} P_{u,a,t}}, \\
B_{\text{target},T}^{(r)} &= (1 - q_T) B_{A,2015}^{(r)}, \\
\text{Penalty}_{T}^{(r)} &= 100 \left( \frac{B_{\text{proj},T}^{(r)}}{B_{\text{fix},T}^{(r)}} - 1 \right), \\
a_{s,T}^{(r)} &= 100 \left[ 1 - \left( \frac{B_{\text{target},T}^{(r)}}{B_{s,T}^{(r)}} \right)^{1/(T-2023)} \right], \quad s \in \{\text{proj}, \text{fix}\}, \\
g_{2015-2023}^{(r)} &= 100 \left[ \left( \frac{B_{A,2023}^{(r)}}{B_{A,2015}^{(r)}} \right)^{1/8} - 1 \right].
\end{aligned}
\tag{S1.2}
$$

Here, $q_T$ is the relative reduction required by the relevant End TB milestone or target. $B_{\text{proj},T}$ used 2023 age-specific rates with the projected age composition at year $T$, whereas $B_{\text{fix},T}$ used the same rates with the 2023 age composition. In both scenarios, the geographic distribution was held at its year-$T$ level and, for deaths, total population size was also held at its year-$T$ level. The required annual reduction $a_{s,T}$ is the uniform proportional decline in age-specific rates from 2023 to $T$ needed to reach the target under the projected ($s = \text{proj}$) or fixed-2023 ($s = \text{fix}$) age composition. The historical annual growth rate $g_{2015-2023}$ was calculated from the same trajectory; positive values indicate an increase.

### S1.4 Decomposition of changes in TB incidence and mortality

Changes were decomposed using the continuous-change method of Horiuchi, Wilmoth, and Pletcher [5]. The historical period 1990–2023 was decomposed using the modelled posterior trajectories of age-specific rates, not the GBD point estimates; the 2024–2035 decomposition used the forecast segments of those trajectories. For incidence, the outcome was the crude incidence rate and the contributions represented changes in age composition, geographic distribution, and age-specific incidence rates. For mortality, the outcome was the number of deaths, with contributions from total population size, age composition, geographic distribution, and age-specific mortality rates. The geographic component represents the age-specific redistribution of the population across UFs; it is zero for a single UF. National and macroregional decompositions were calculated directly from the corresponding age-by-UF data, rather than by summing UF-specific components. The decomposition was expressed as

$$
\begin{aligned}
\Delta R_{A,t}^{I,(r)} &= C_{\text{age},A,t}^{I,(r)} + C_{\text{geo},A,t}^{I,(r)} + C_{\text{rate},A,t}^{I,(r)}, \\
\Delta D_{A,t}^{(r)} &= C_{\text{pop},A,t}^{D,(r)} + C_{\text{age},A,t}^{D,(r)} + C_{\text{geo},A,t}^{D,(r)} + C_{\text{rate},A,t}^{D,(r)}.
\end{aligned}
\tag{S1.3}
$$

Here, $R^I$ denotes the crude incidence rate and $D$ the number of deaths; each $C$ is the contribution of the indicated factor to the corresponding outcome. Contributions were calculated for each annual transition and posterior trajectory, and summed across years for the reporting windows. The component contributions therefore add to the total change within each trajectory.

The main window summaries covered 2015–2030, 2026–2030, and 2026–2035. For the first window, relative contributions were expressed as percentages of the 2015 burden; for the latter two windows, they were expressed relative to the 2026 burden. The annual decomposition covered 1990–2035. Window-level totals and contributions were summarised across posterior trajectories using medians and 95% uncertainty intervals. Annual component series were summarised using posterior means to preserve additivity across components.

### S1.5 Analysis periods and End TB milestones

The primary assessment year was 2030, with 2035 as the extended forecast horizon. The WHO End TB Strategy defines milestones and targets as relative reductions from 2015 in the TB incidence rate and the number of TB deaths: incidence-rate reductions of 50% by 2025, 80% by 2030, and 90% by 2035; and reductions in the number of TB deaths of 75%, 90%, and 95%, respectively [6]. The corresponding target burden in each posterior trajectory was calculated from that trajectory's modelled 2015 baseline. Because the analytical GBD cause used here excludes HIV-associated TB, comparisons of the modelled incidence and mortality burdens with the all-form End TB milestones and targets are partial and do not represent the complete TB burden.

### S1.6 Retrospective model assessment

Retrospective assessments evaluated forecast dynamics using historical training origins. For incidence, the primary assessment used origins 2008, 2011, 2013, and 2016, with forecasts evaluated through 2019; secondary assessments used origins 2011 and 2016 and extended the evaluation through 2023. For mortality, retrospective assessments used origins 2011 and 2016.

For incidence, national coverage of the 95% predictive intervals was 71% across the four-origin primary assessment; for the 2016 origin, coverage was 47% in the primary assessment (forecasts through 2019) and 51% in the secondary assessment (forecasts through 2023). For mortality, coverage at the 2011 origin was close to nominal for UFs and 89–90% for macroregions and Brazil; at the 2016 origin, it was clearly below nominal, particularly for macroregions and Brazil. These results indicate that retrospective coverage was not uniformly nominal and should not be described as comprehensive predictive validation.

The retrospective intervals did not reproduce the full uncertainty construction used for the final estimates. For incidence, the replay used the final forecast dynamics, included observation noise for UF-level assessments but not for Brazil or macroregions, and omitted the persistent level-offset component. For mortality, the replay included the persistent level-offset component but did not add observation noise or recalibrate geographic dependence at each retrospective origin. Thus, the retrospective assessments tested the forecast dynamics rather than the complete construction of the final uncertainty intervals.

### S1.7 Interpretation and reporting considerations

The analysis is conditional on the selected state-space structure, the specified geographic dependence, and the deterministic population bridge. Population uncertainty was not propagated, and the 95+ population share was held at its UF-specific 2023 value. The epidemiological series are GBD modelled estimates rather than direct re-analyses of individual-level notification or death records. The analytical cause excludes HIV-associated TB; therefore, comparisons with all-form End TB targets do not represent the complete TB burden. Decomposition components describe mathematical contributions to changes in the selected burden measures and should not be interpreted as causal effects.

The reporting of data sources, transformations, modelling assumptions, uncertainty, and limitations follows the principles of the Guidelines for Accurate and Transparent Health Estimates Reporting (GATHER) [7].
