## Supplementary_File_S2_Incidence_Atlas for "Population aging and progress toward the End TB Strategy targets in Brazil, 1990–2035"

### Incidence Atlas

Tuberculosis incidence in Brazil, five macroregions, and 27 federative units, 1990–2035. GBD 2023 estimates (1990–2023) and model forecasts (2024–2035).

---

Age-specific incidence rates and aggregate incidence indicators were estimated using the Bayesian state-space model described in Supplementary File S1. The continuous blue line represents the posterior median (historical fit, 1990–2023; forecast, 2024–2035), and the pale blue area represents the corresponding 95% uncertainty interval, including persistent uncertainty in the underlying epidemiological level. Hollow gray circles and thin whiskers represent GBD 2023 estimates and their 95% uncertainty intervals. Dashed vertical lines mark 2023 and 2030. Estimates refer to the GBD cause “Tuberculosis”, which excludes HIV-associated tuberculosis. Age-specific and crude incidence rates are expressed per 100,000 persons; incident cases are expressed in thousands.

#### Contents



| | |
|---|---|
| **Brazil** | **2** |
| **North** | **4** |
| Acre | 6 |
| Amapá | 8 |
| Amazonas | 10 |
| Pará | 12 |
| Rondônia | 14 |
| Roraima | 16 |
| Tocantins | 18 |
| **Northeast** | **20** |
| Alagoas | 22 |
| Bahia | 24 |
| Ceará | 26 |
| Maranhão | 28 |
| Paraíba | 30 |
| Pernambuco | 32 |
| Piauí | 34 |
| Rio Grande do Norte | 36 |
| Sergipe | 38 |
| **Central-West** | **40** |
| Federal District | 42 |
| Goiás | 44 |
| Mato Grosso | 46 |
| Mato Grosso do Sul | 48 |
| **Southeast** | **50** |
| Espírito Santo | 52 |
| Minas Gerais | 54 |
| Rio de Janeiro | 56 |
| São Paulo | 58 |
| **South** | **60** |
| Paraná | 62 |
| Rio Grande do Sul | 64 |
| Santa Catarina | 66 |

### Brazil

Age-specific TB incidence rates

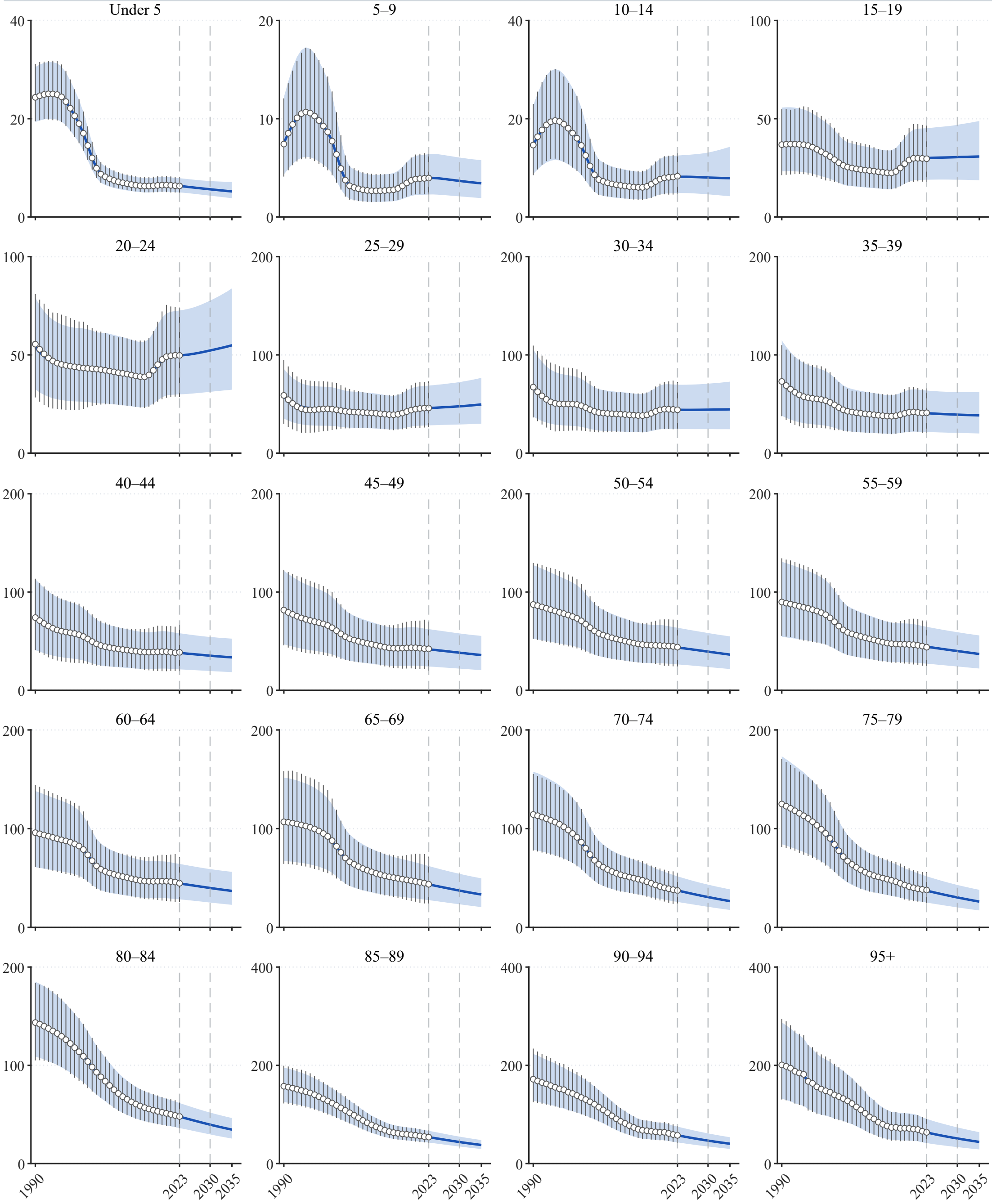


Incidence rates per 100,000 persons. Blue line: model median (fit 1990–2023, forecast 2024–2035). Pale blue band: model 95% UI. Hollow circles and whiskers: GBD 2023 estimates and 95% UI. Vertical lines: 2023 and 2030.

### Brazil

Aggregate TB incidence indicators

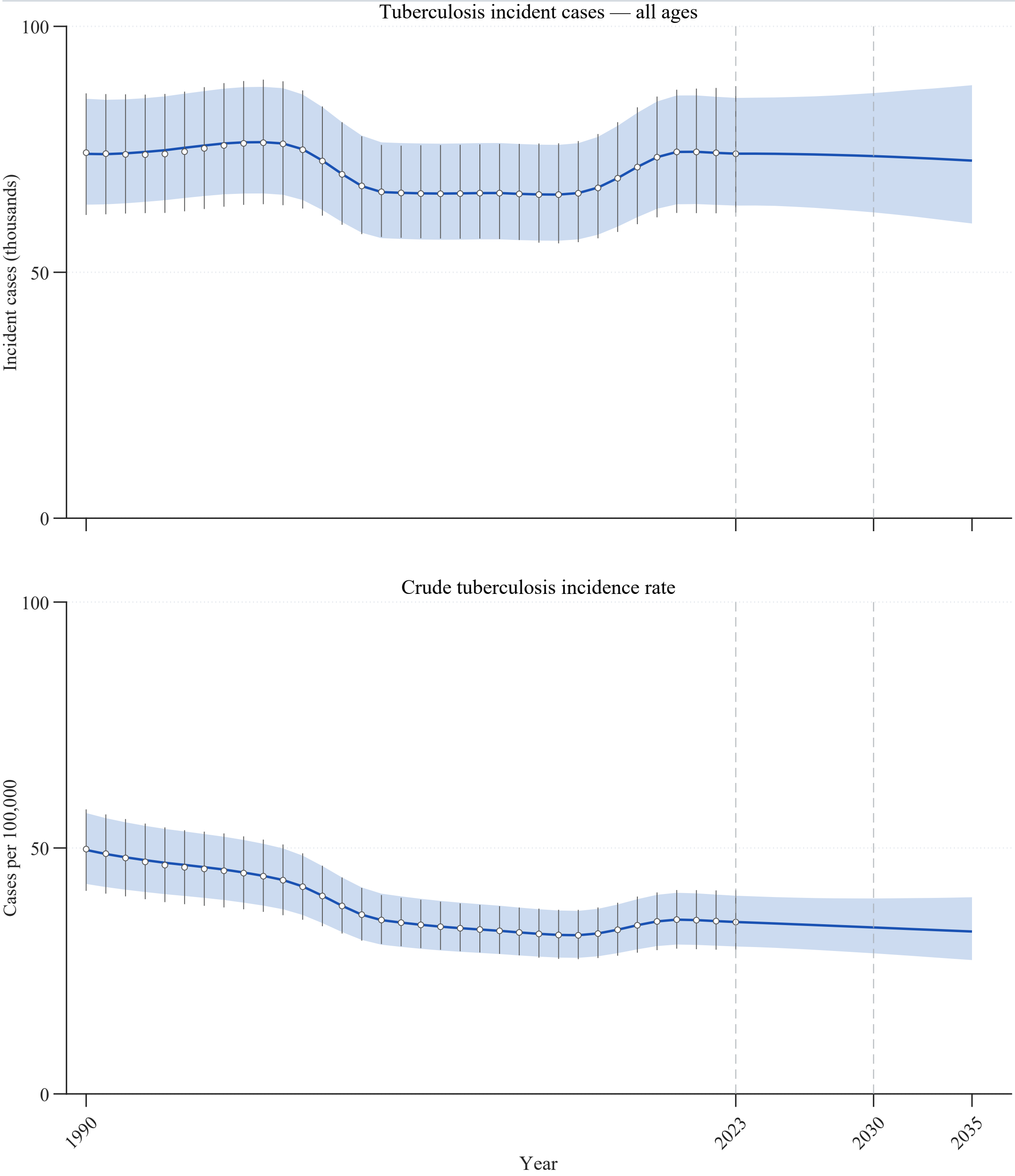


Incident cases (thousands) and crude rate per 100,000 persons. Blue line: model median (fit 1990–2023, forecast 2024–2035). Pale blue band: model 95% UI. Hollow circles and whiskers: GBD 2023 estimates and 95% UI. Vertical lines: 2023 and 2030.

### North

Age-specific TB incidence rates

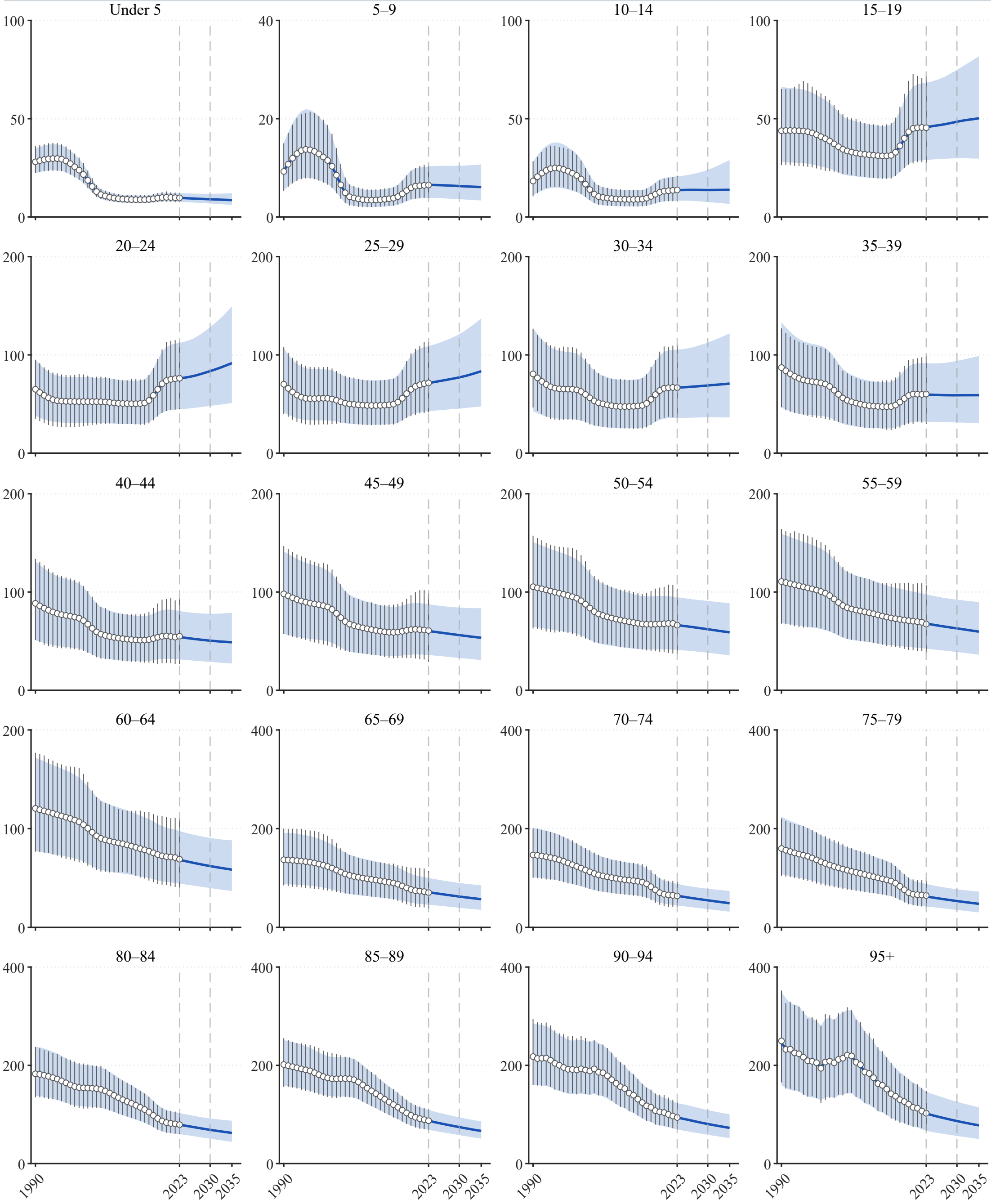


Incidence rates per 100,000 persons. Blue line: model median (fit 1990–2023, forecast 2024–2035). Pale blue band: model 95% UI. Hollow circles and whiskers: GBD 2023 estimates and 95% UI. Vertical lines: 2023 and 2030.

### North

Aggregate TB incidence indicators

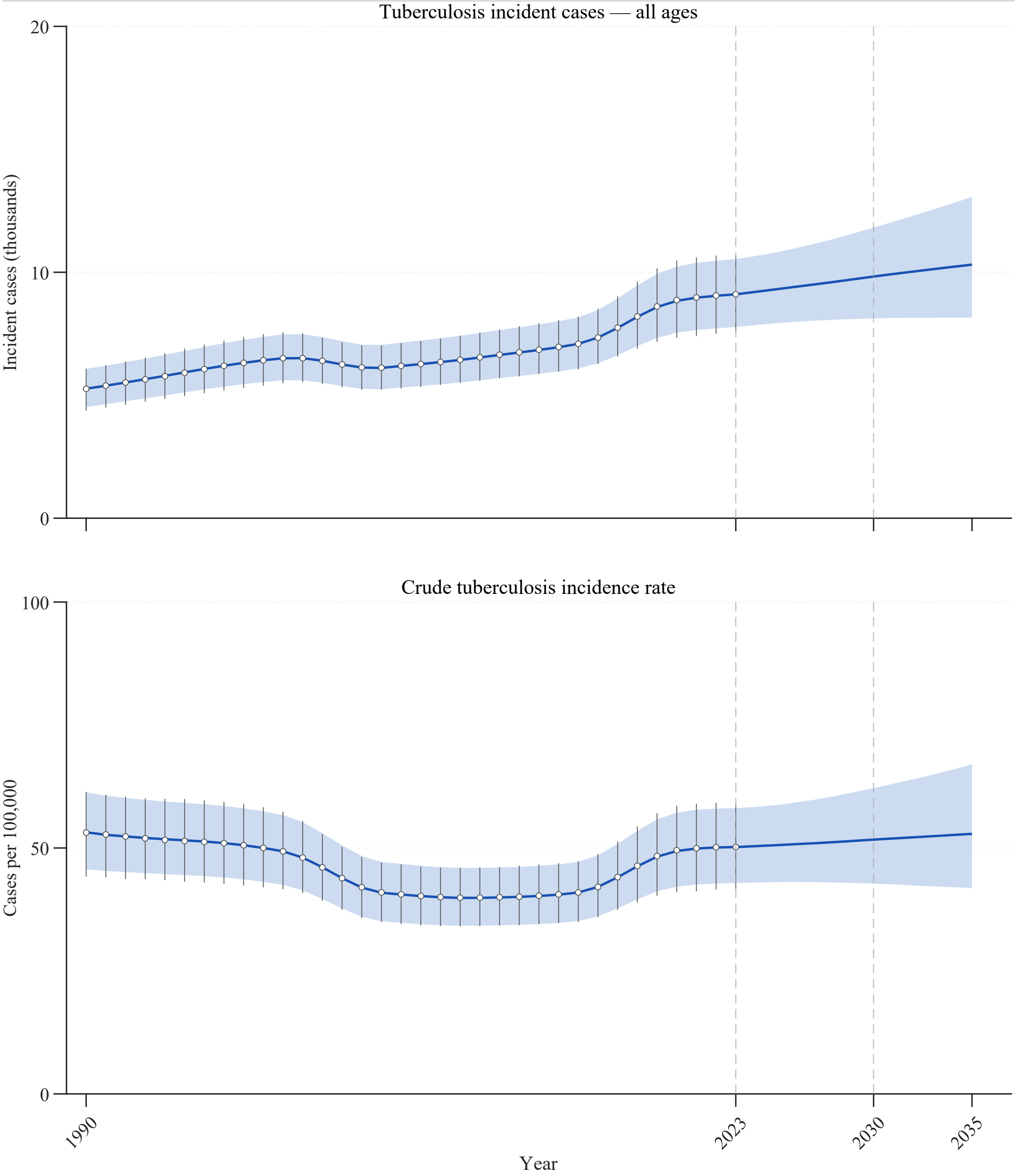


Incident cases (thousands) and crude rate per 100,000 persons. Blue line: model median (fit 1990–2023, forecast 2024–2035). Pale blue band: model 95% UI. Hollow circles and whiskers: GBD 2023 estimates and 95% UI. Vertical lines: 2023 and 2030.

### Acre

Age-specific TB incidence rates

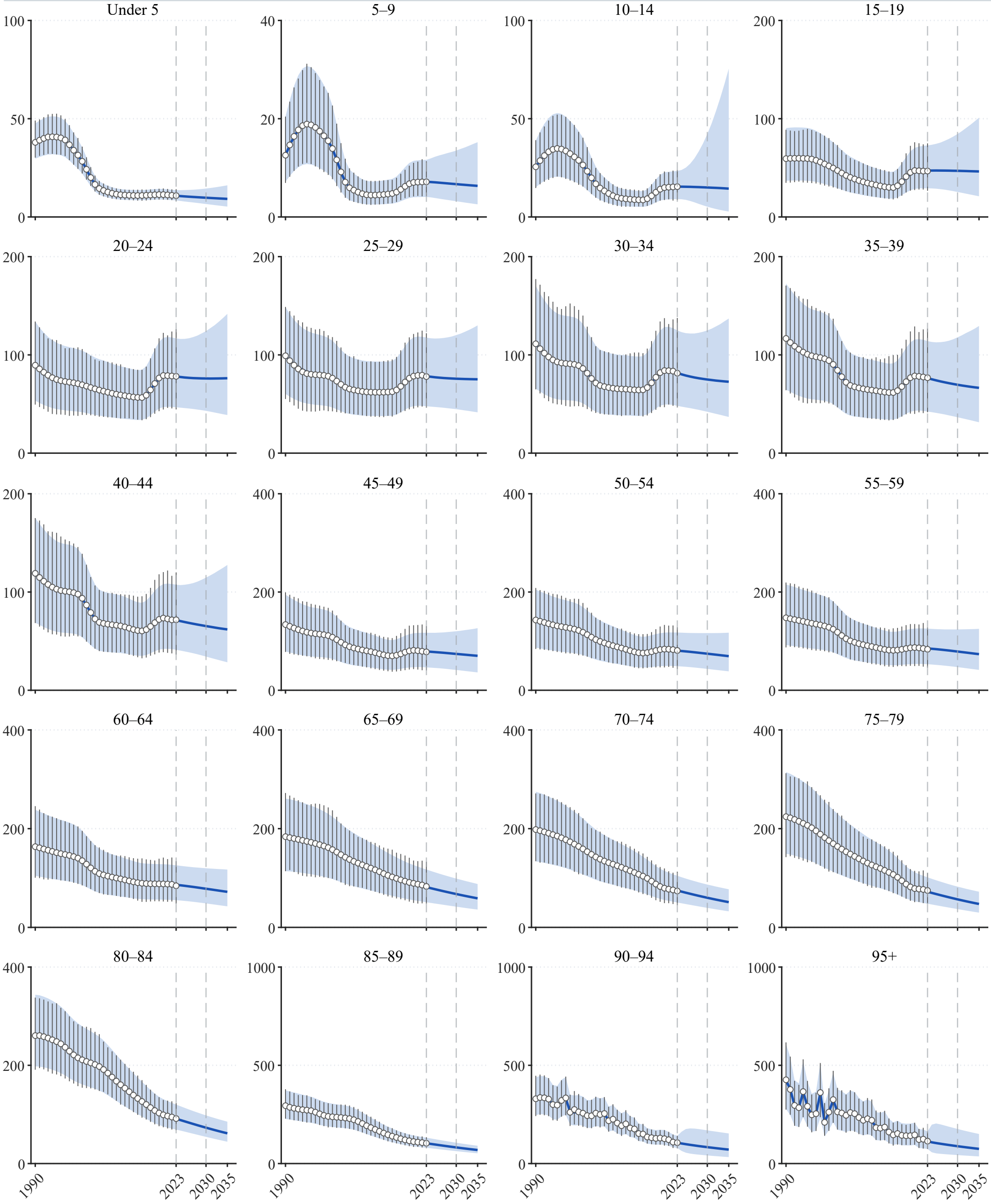


Incidence rates per 100,000 persons. Blue line: model median (fit 1990–2023, forecast 2024–2035). Pale blue band: model 95% UI. Hollow circles and whiskers: GBD 2023 estimates and 95% UI. Vertical lines: 2023 and 2030.

### Acre

Aggregate TB incidence indicators

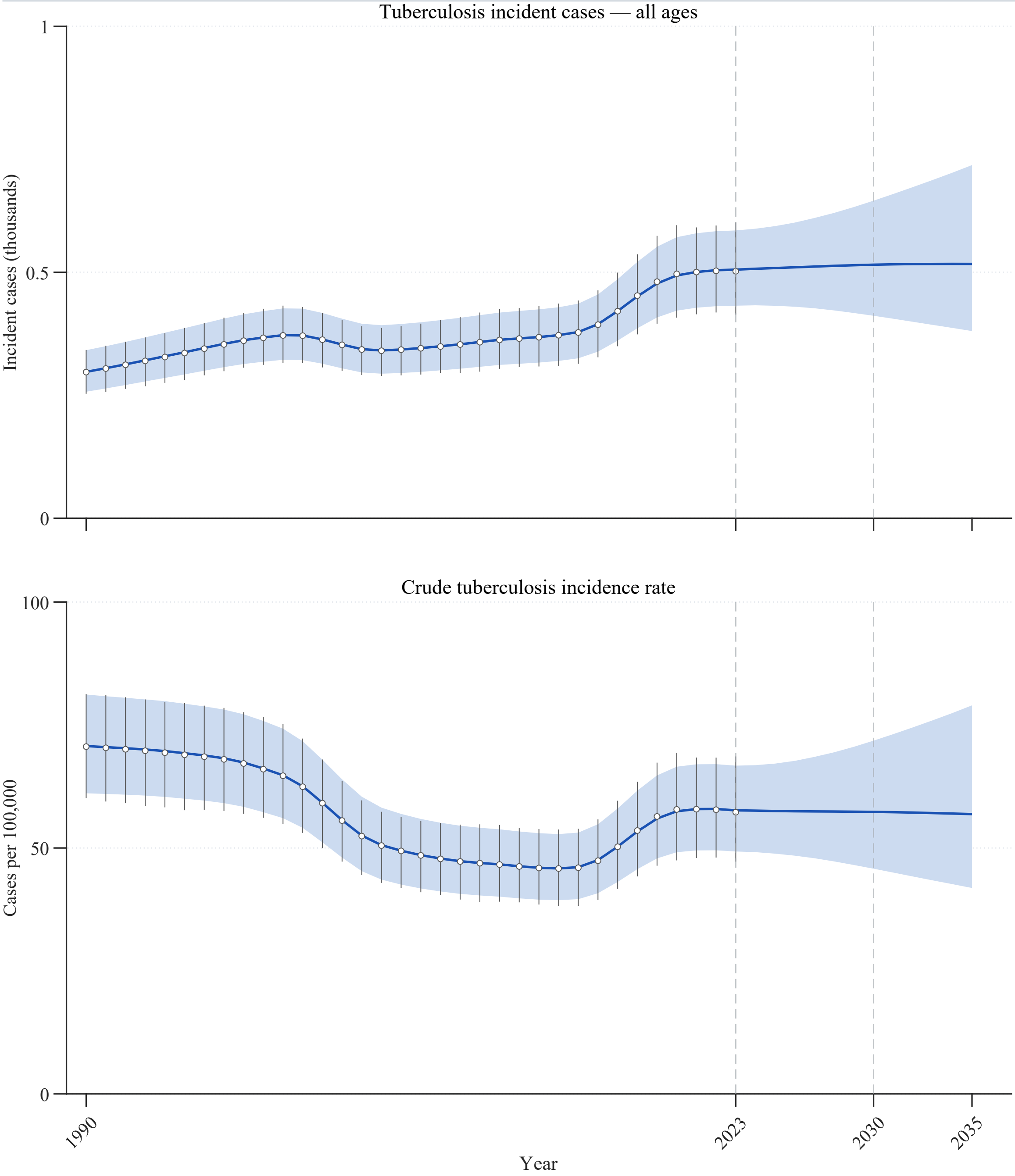


Incident cases (thousands) and crude rate per 100,000 persons. Blue line: model median (fit 1990–2023, forecast 2024–2035). Pale blue band: model 95% UI. Hollow circles and whiskers: GBD 2023 estimates and 95% UI. Vertical lines: 2023 and 2030.

### Amapá

Age-specific TB incidence rates

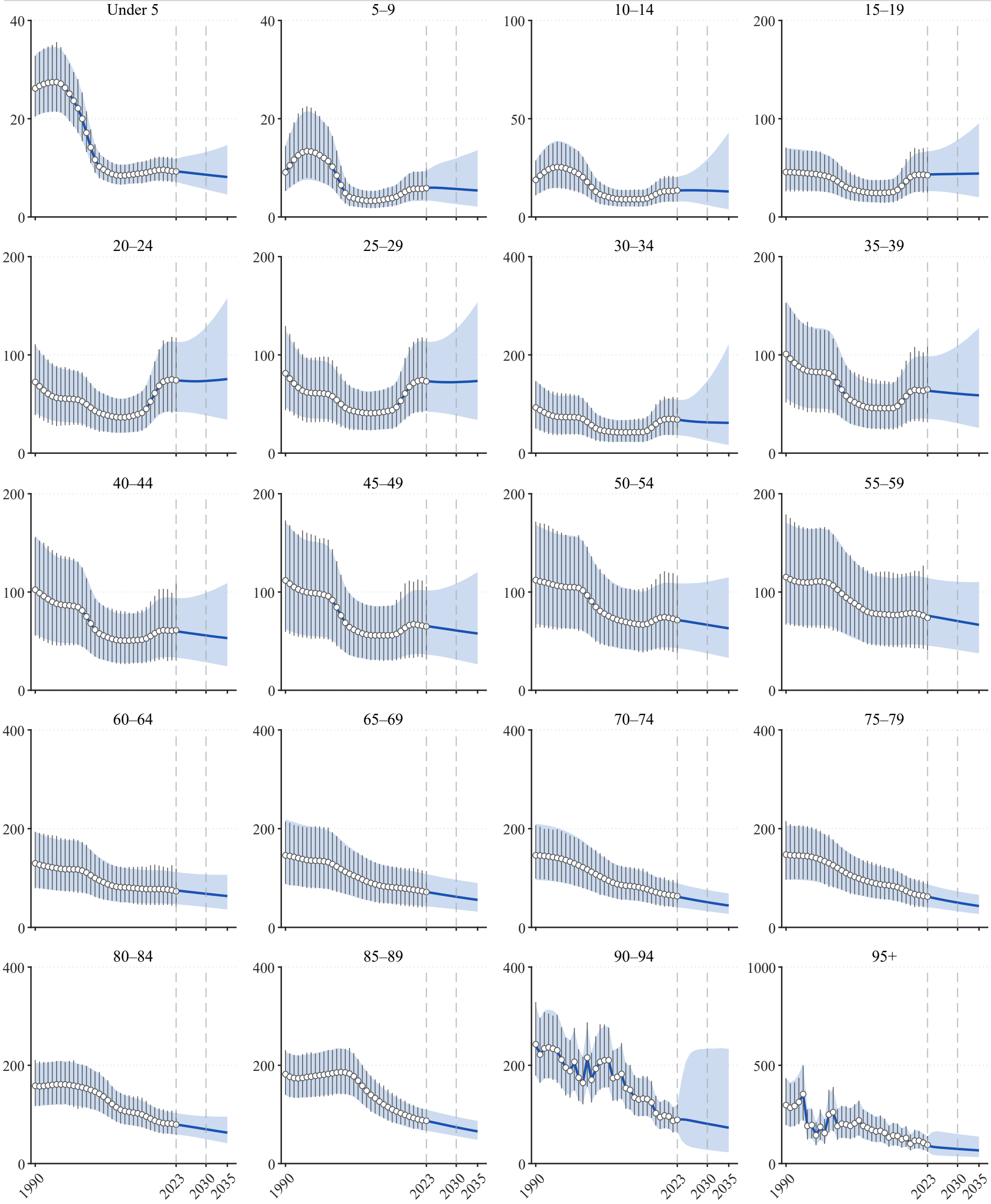


Incidence rates per 100,000 persons. Blue line: model median (fit 1990–2023, forecast 2024–2035). Pale blue band: model 95% UI. Hollow circles and whiskers: GBD 2023 estimates and 95% UI. Vertical lines: 2023 and 2030.

### Amapá

Aggregate TB incidence indicators

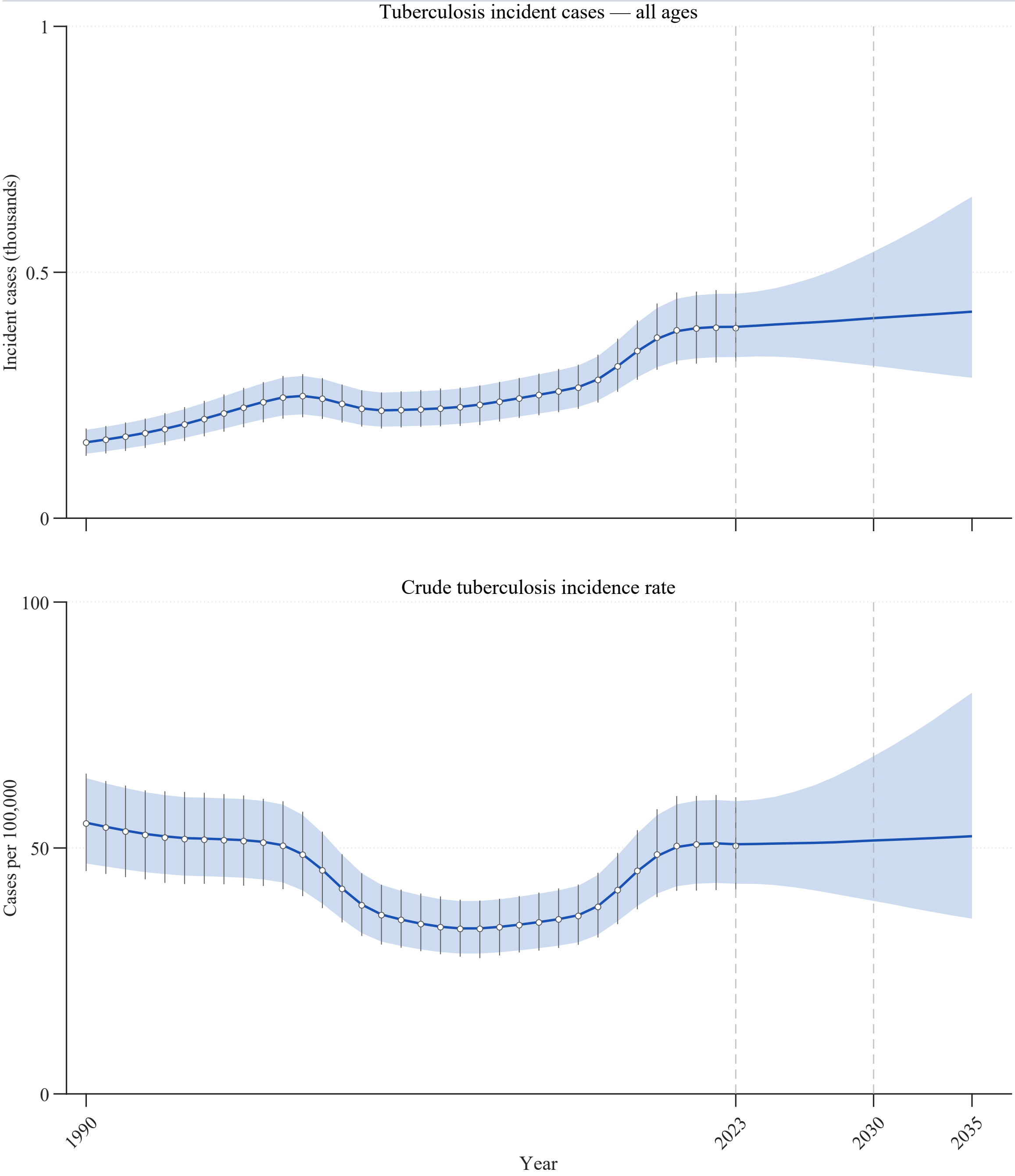


Incident cases (thousands) and crude rate per 100,000 persons. Blue line: model median (fit 1990–2023, forecast 2024–2035). Pale blue band: model 95% UI. Hollow circles and whiskers: GBD 2023 estimates and 95% UI. Vertical lines: 2023 and 2030.

### Amazonas

Age-specific TB incidence rates

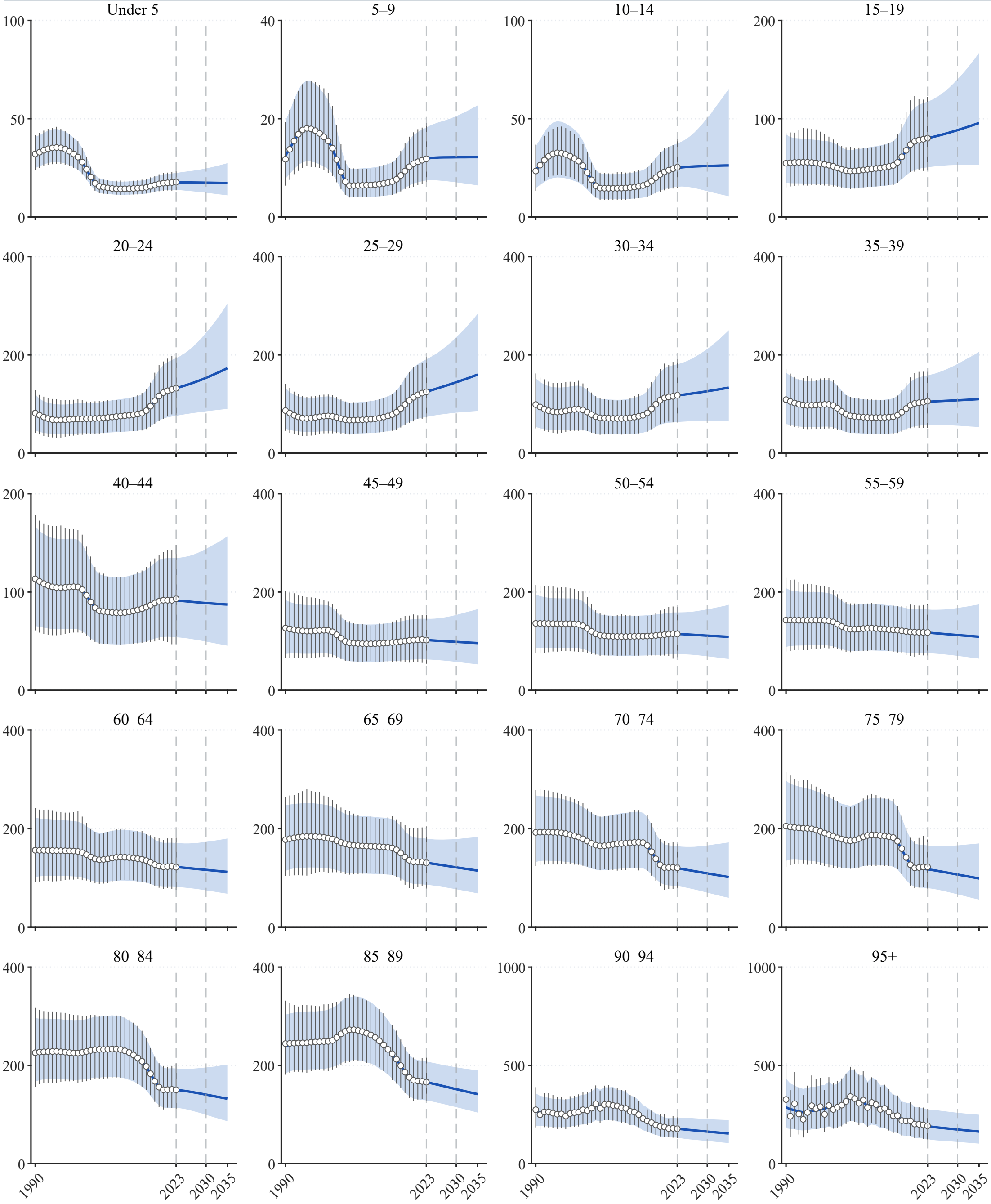


Incidence rates per 100,000 persons. Blue line: model median (fit 1990–2023, forecast 2024–2035). Pale blue band: model 95% UI. Hollow circles and whiskers: GBD 2023 estimates and 95% UI. Vertical lines: 2023 and 2030.

### Amazonas

Aggregate TB incidence indicators

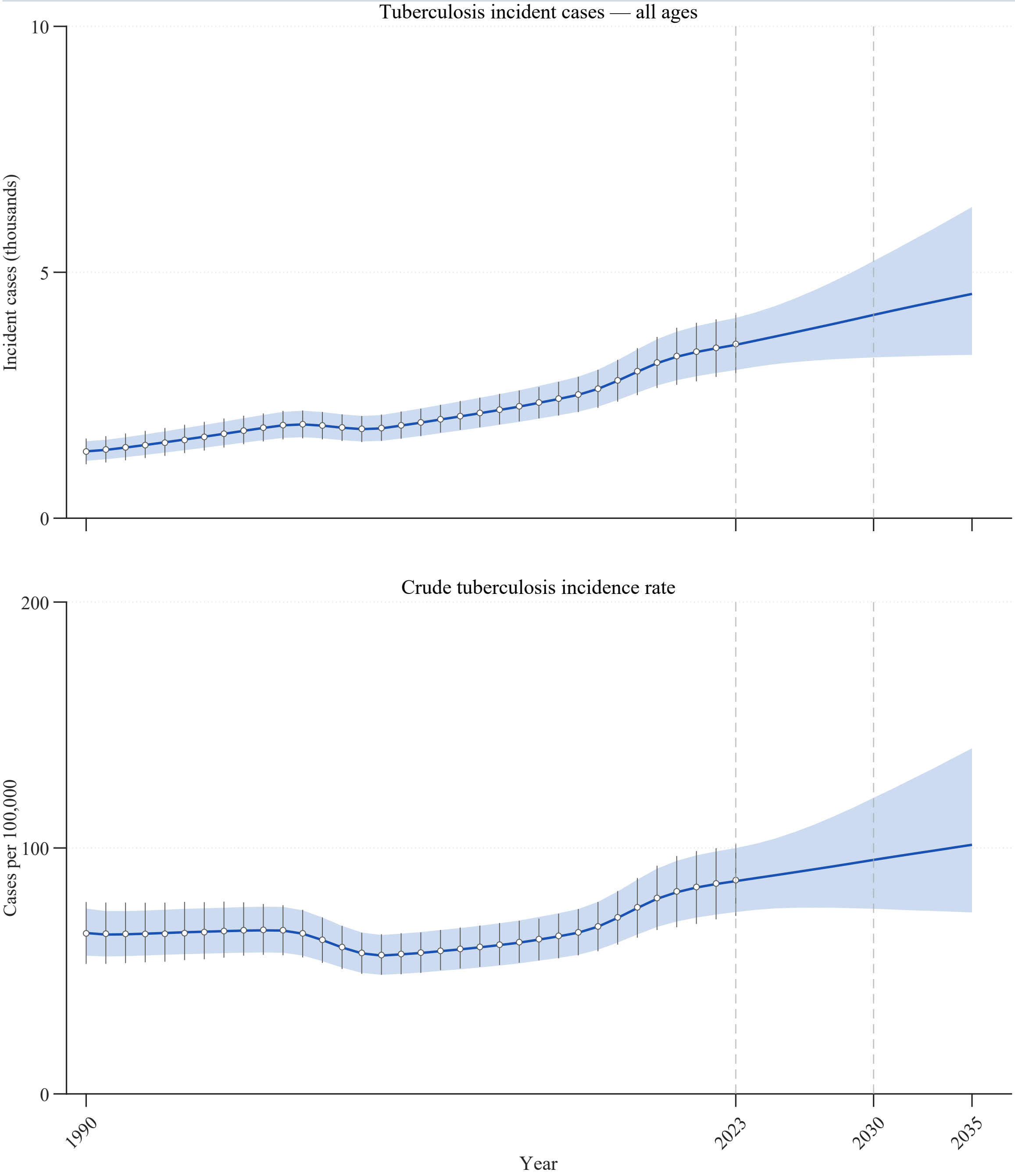


Incident cases (thousands) and crude rate per 100,000 persons. Blue line: model median (fit 1990–2023, forecast 2024–2035). Pale blue band: model 95% UI. Hollow circles and whiskers: GBD 2023 estimates and 95% UI. Vertical lines: 2023 and 2030.

### Pará

Age-specific TB incidence rates

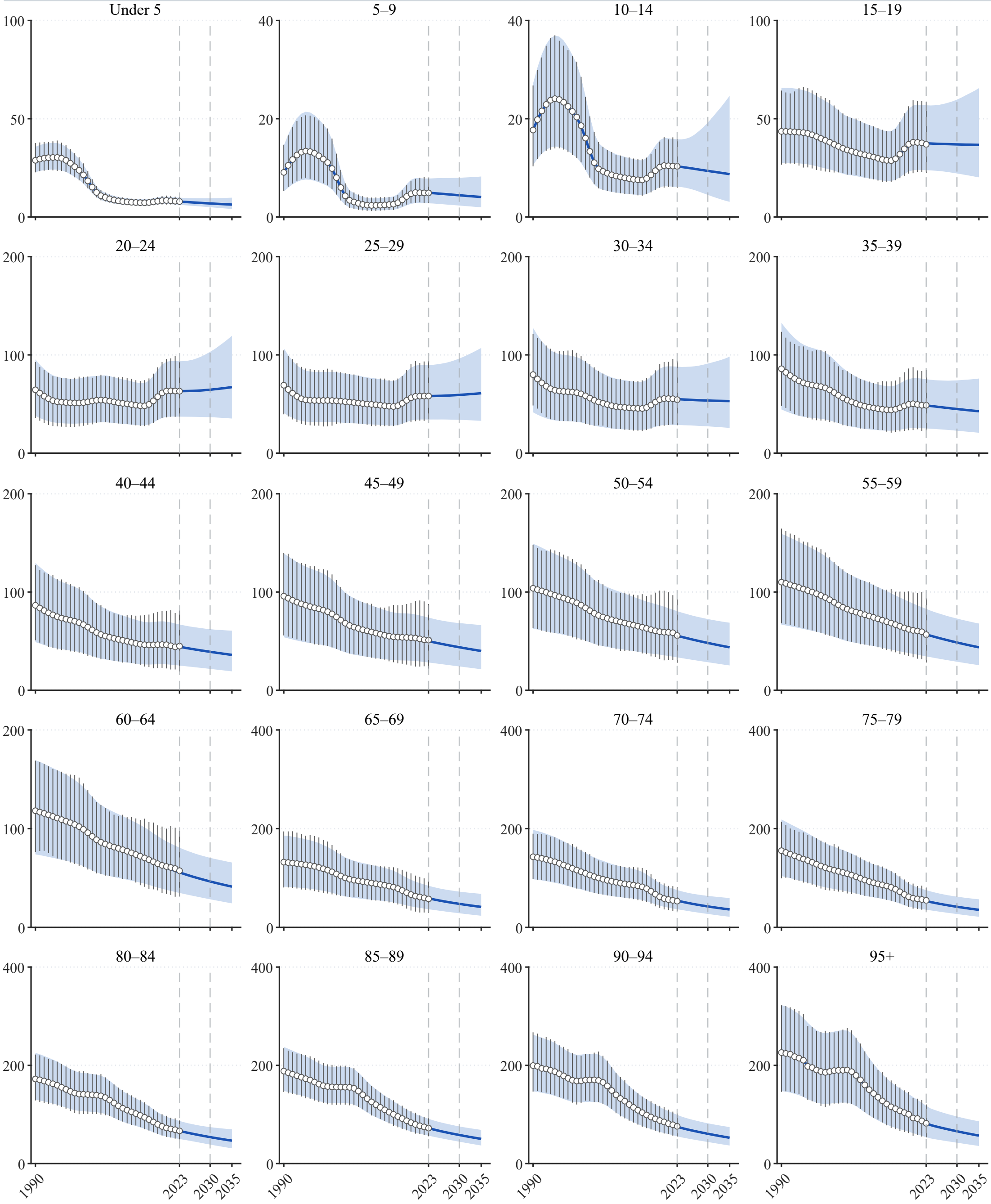


Incidence rates per 100,000 persons. Blue line: model median (fit 1990–2023, forecast 2024–2035). Pale blue band: model 95% UI. Hollow circles and whiskers: GBD 2023 estimates and 95% UI. Vertical lines: 2023 and 2030.

### Pará

Aggregate TB incidence indicators

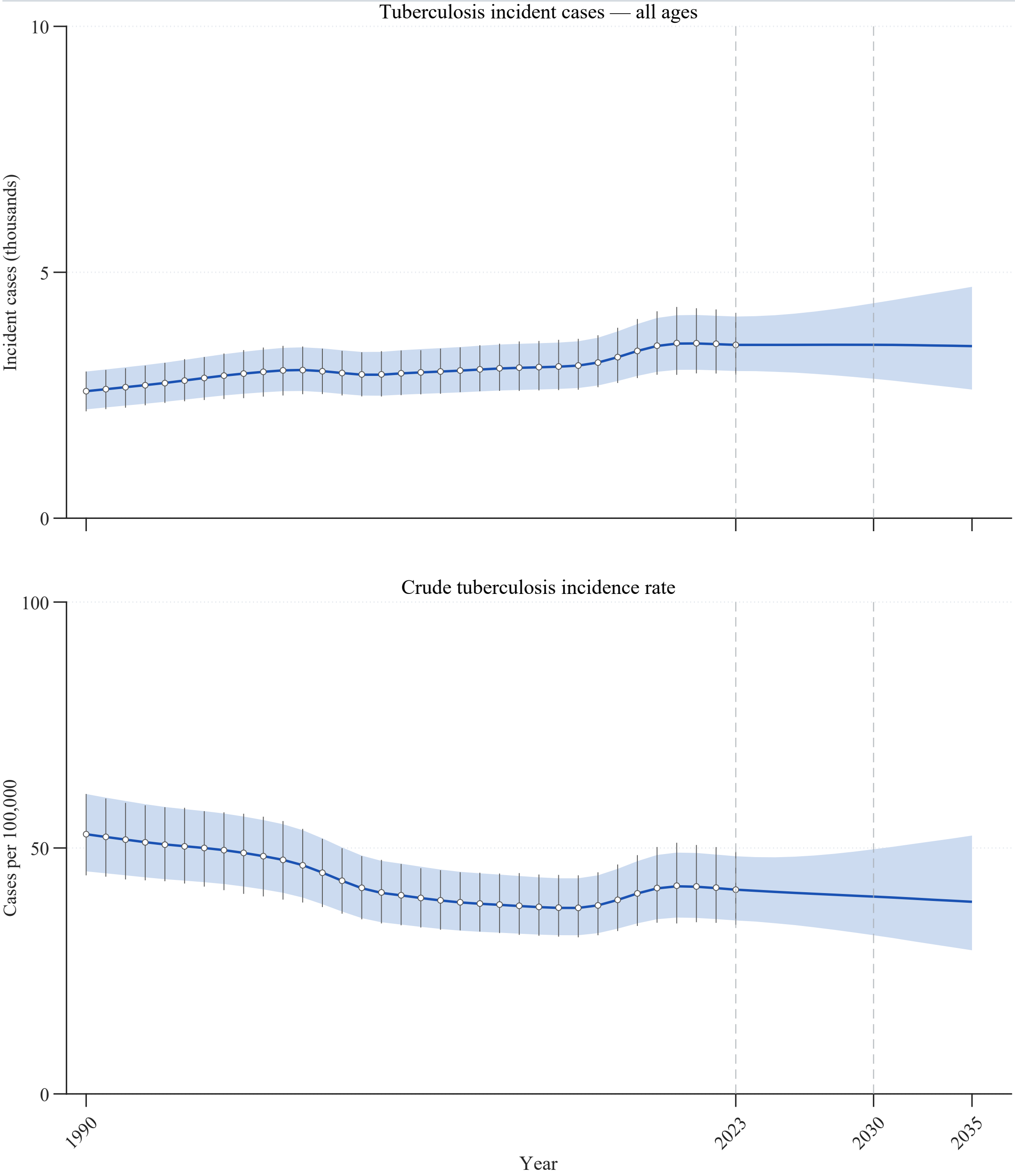



Incident cases (thousands) and crude rate per 100,000 persons. Blue line: model median (fit 1990–2023, forecast 2024–2035). Pale blue band: model 95% UI. Hollow circles and whiskers: GBD 2023 estimates and 95% UI. Vertical lines: 2023 and 2030.

### Rondônia

Age-specific TB incidence rates

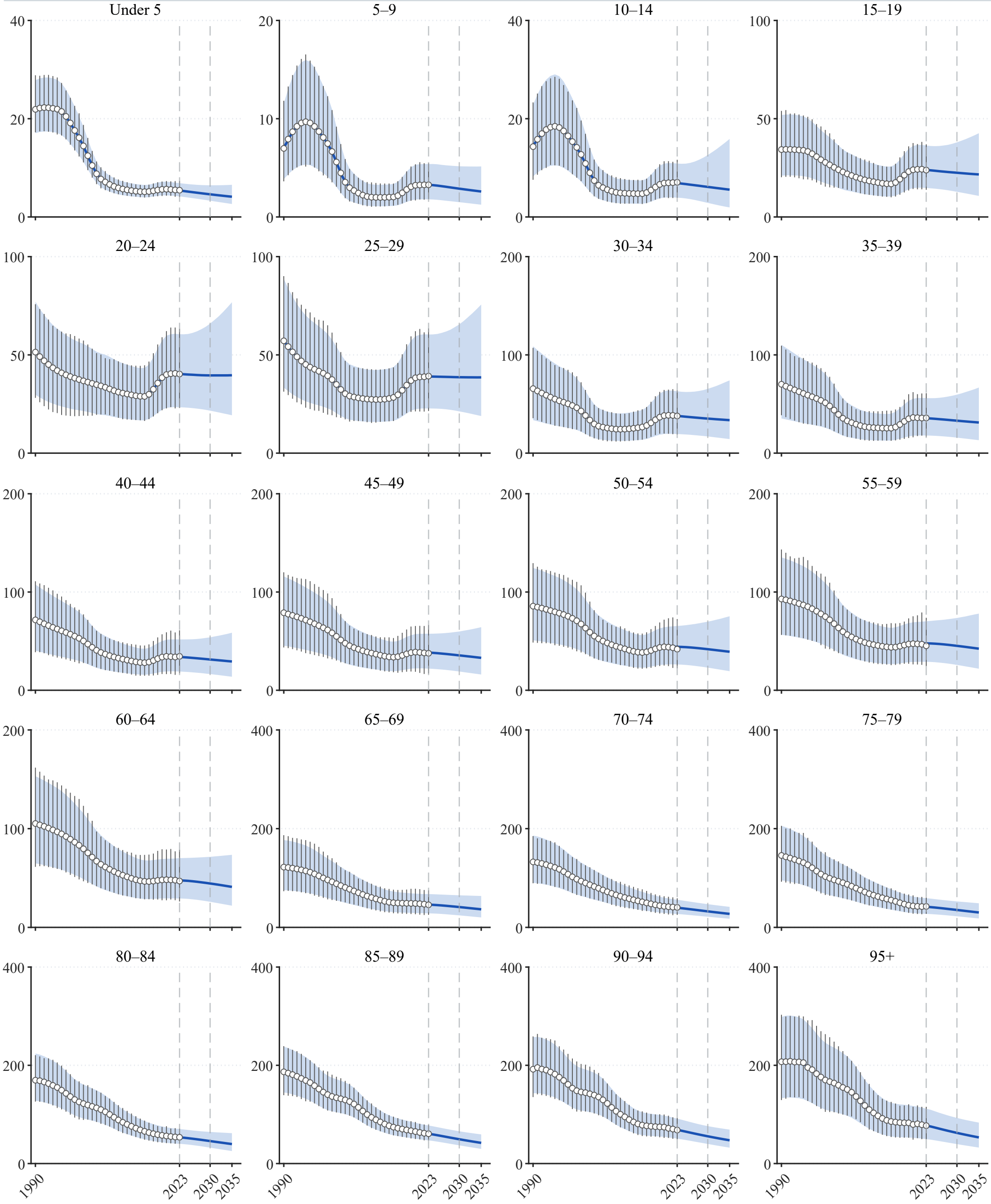


Incidence rates per 100,000 persons. Blue line: model median (fit 1990–2023, forecast 2024–2035). Pale blue band: model 95% UI. Hollow circles and whiskers: GBD 2023 estimates and 95% UI. Vertical lines: 2023 and 2030.

### Rondônia

Aggregate TB incidence indicators

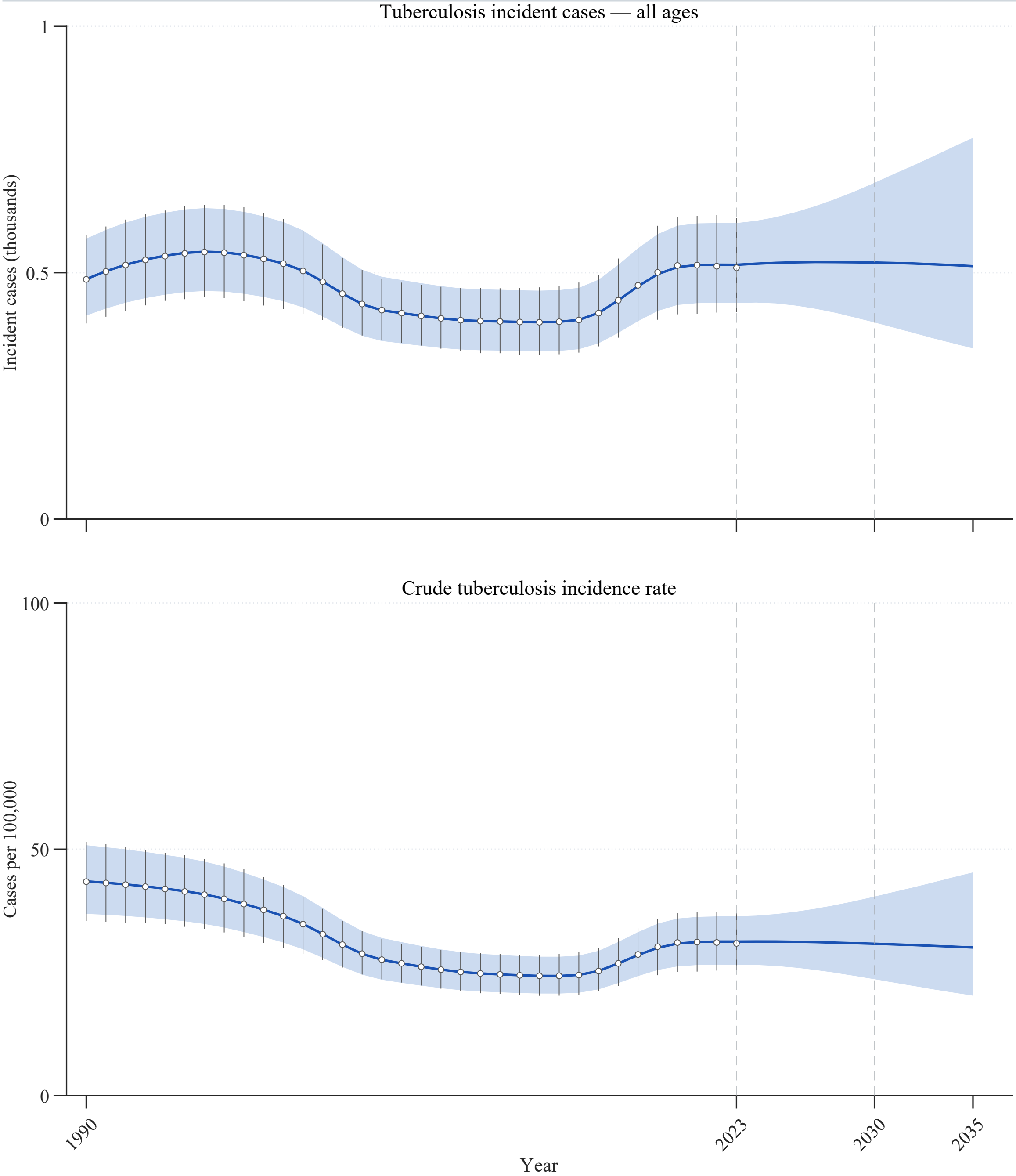



Incident cases (thousands) and crude rate per 100,000 persons. Blue line: model median (fit 1990–2023, forecast 2024–2035). Pale blue band: model 95% UI. Hollow circles and whiskers: GBD 2023 estimates and 95% UI. Vertical lines: 2023 and 2030.

### Roraima

Age-specific TB incidence rates

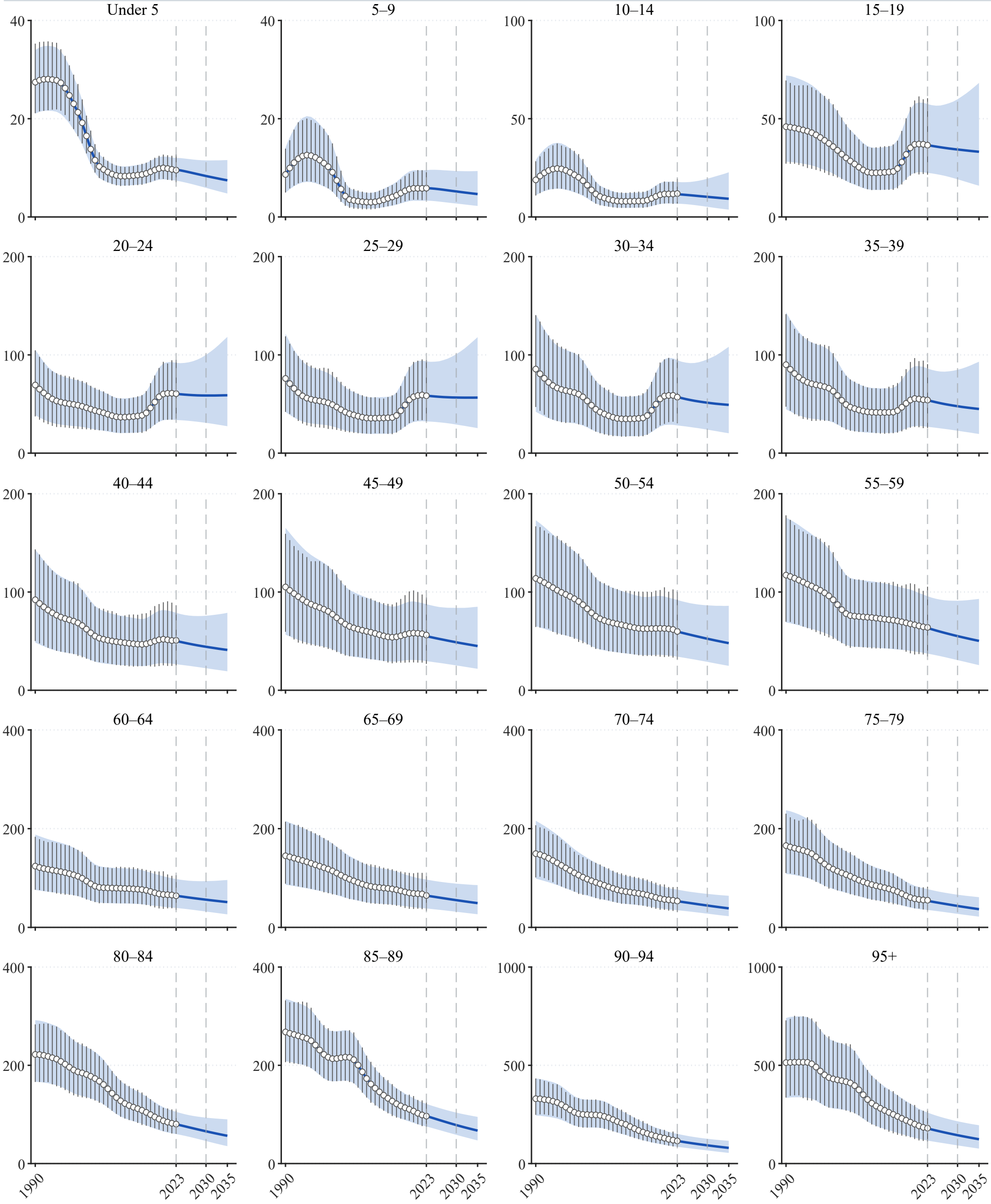


Incidence rates per 100,000 persons. Blue line: model median (fit 1990–2023, forecast 2024–2035). Pale blue band: model 95% UI. Hollow circles and whiskers: GBD 2023 estimates and 95% UI. Vertical lines: 2023 and 2030.

### Roraima

Aggregate TB incidence indicators

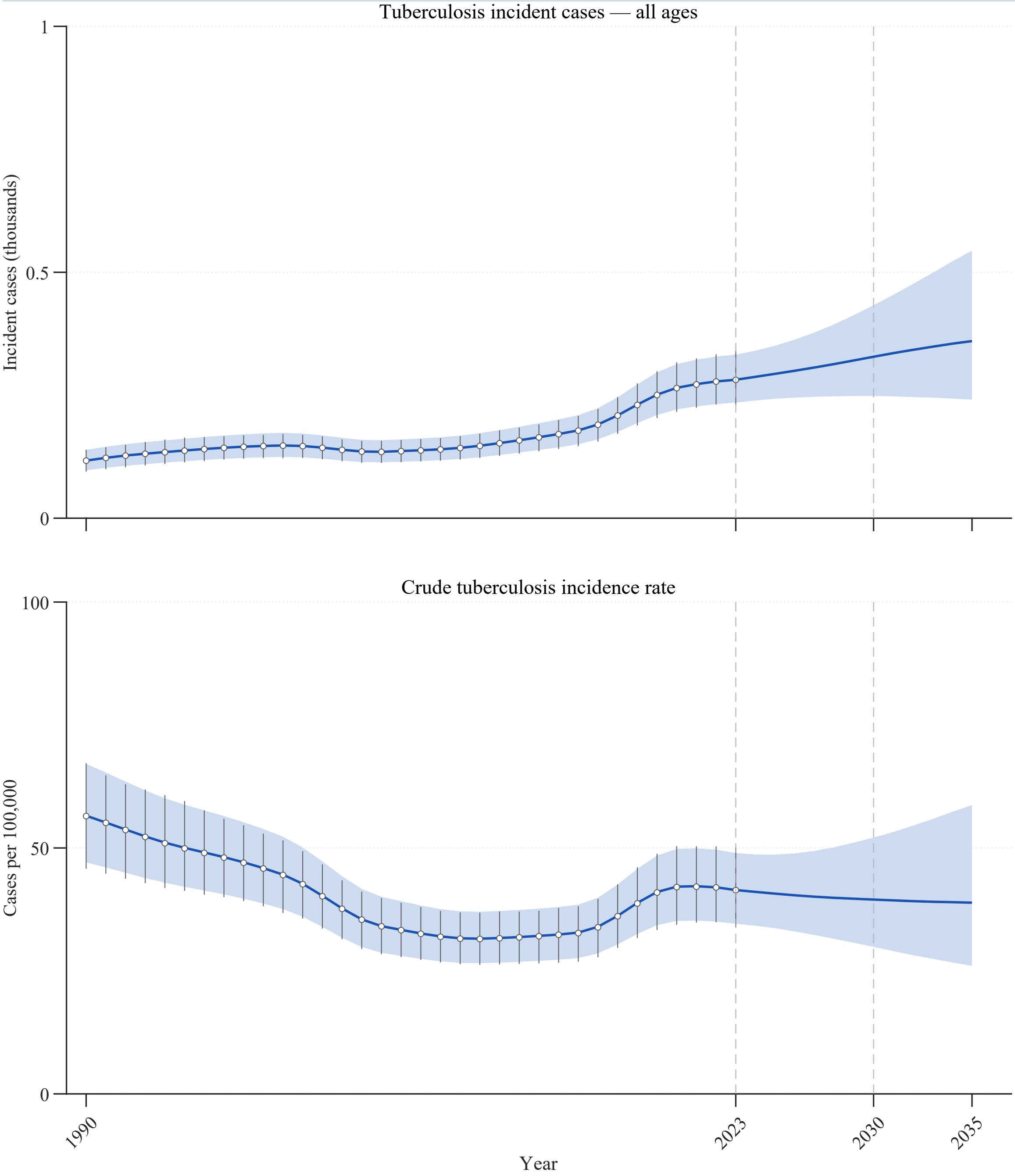


Incident cases (thousands) and crude rate per 100,000 persons. Blue line: model median (fit 1990–2023, forecast 2024–2035). Pale blue band: model 95% UI. Hollow circles and whiskers: GBD 2023 estimates and 95% UI. Vertical lines: 2023 and 2030.

### Tocantins

Age-specific TB incidence rates

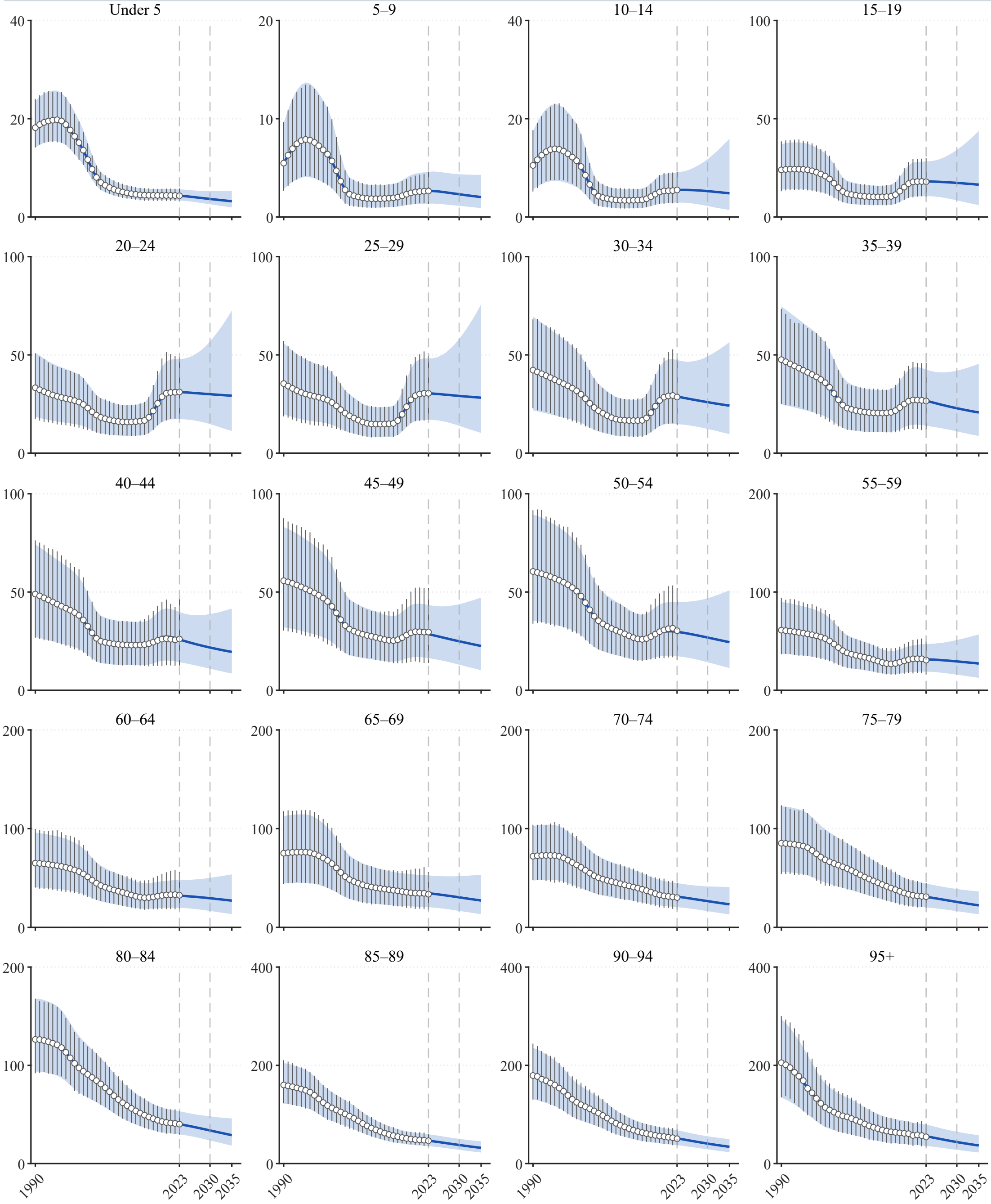


Incidence rates per 100,000 persons. Blue line: model median (fit 1990–2023, forecast 2024–2035). Pale blue band: model 95% UI. Hollow circles and whiskers: GBD 2023 estimates and 95% UI. Vertical lines: 2023 and 2030.

### Tocantins

Aggregate TB incidence indicators

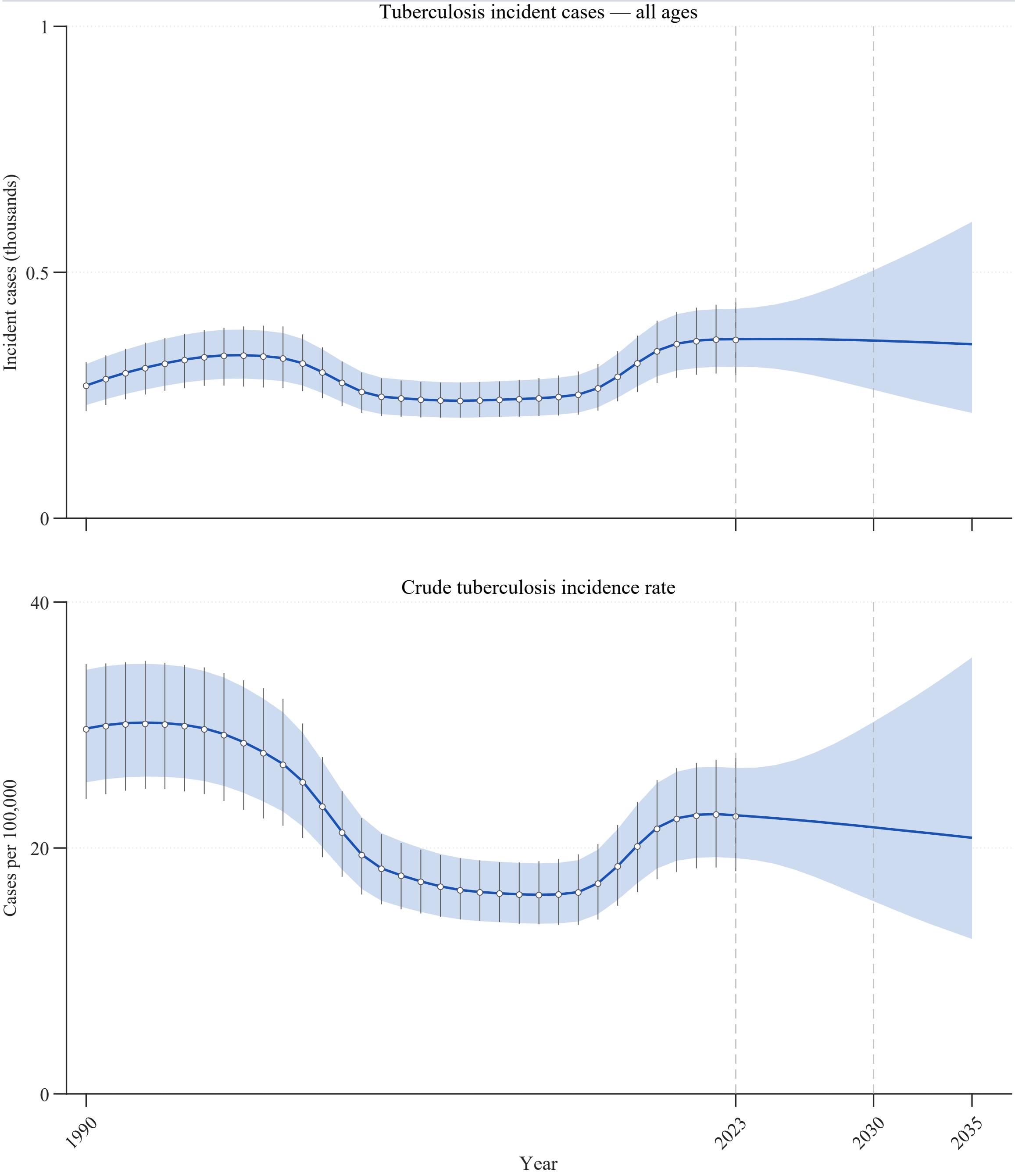


Incident cases (thousands) and crude rate per 100,000 persons. Blue line: model median (fit 1990–2023, forecast 2024–2035). Pale blue band: model 95% UI. Hollow circles and whiskers: GBD 2023 estimates and 95% UI. Vertical lines: 2023 and 2030.

### Northeast

Age-specific TB incidence rates

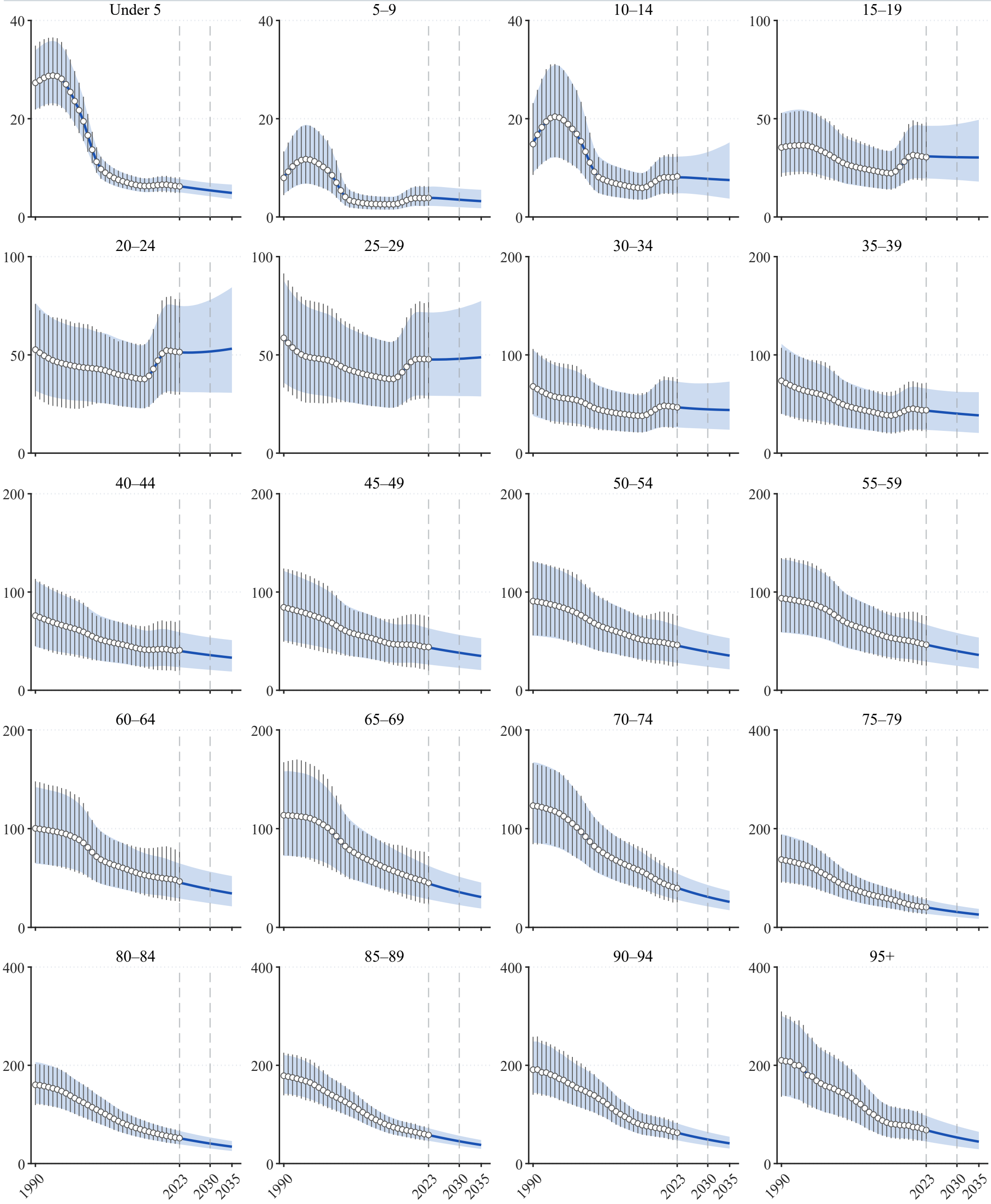


Incidence rates per 100,000 persons. Blue line: model median (fit 1990–2023, forecast 2024–2035). Pale blue band: model 95% UI. Hollow circles and whiskers: GBD 2023 estimates and 95% UI. Vertical lines: 2023 and 2030.

### Northeast

Aggregate TB incidence indicators

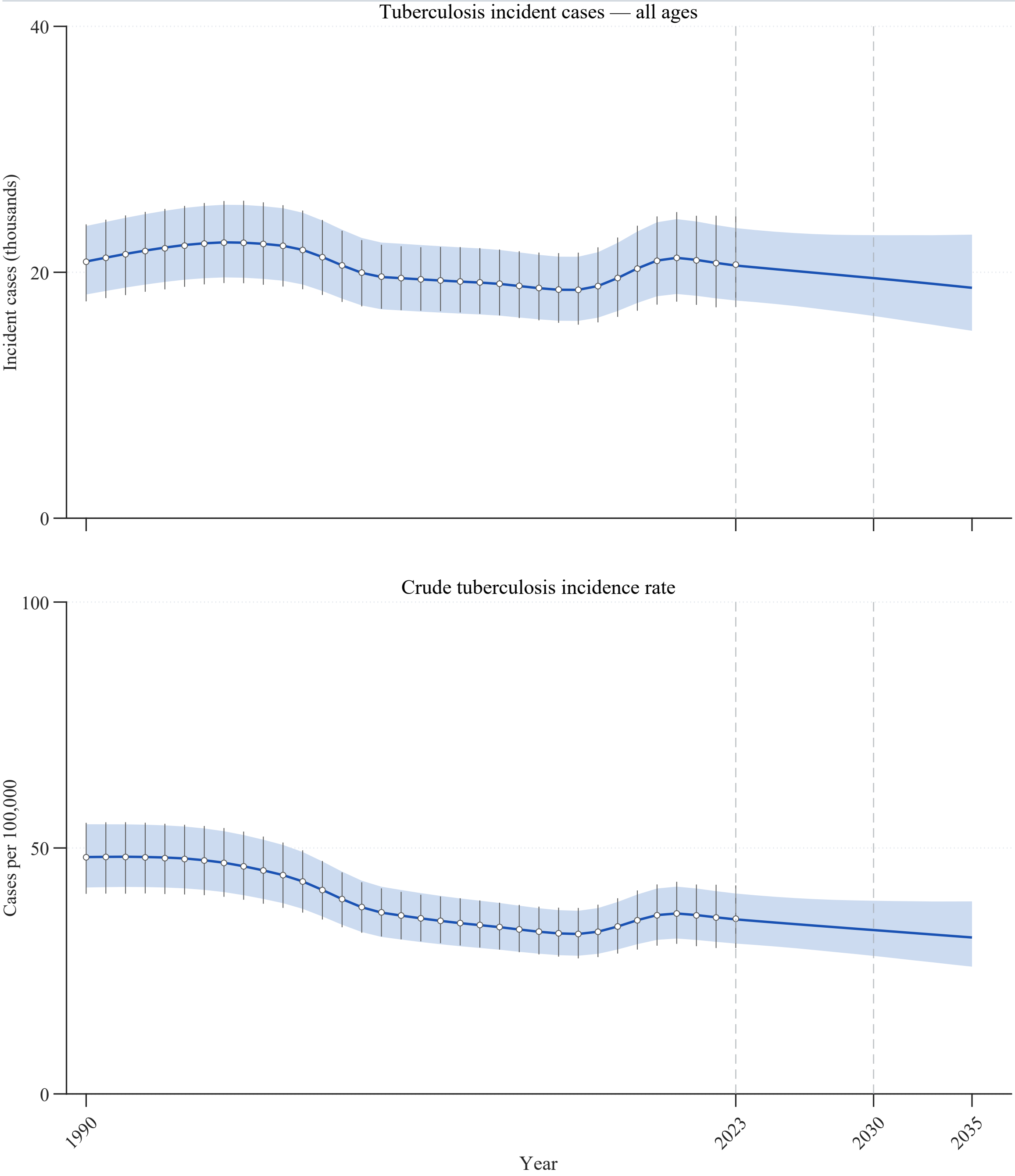


Incident cases (thousands) and crude rate per 100,000 persons. Blue line: model median (fit 1990–2023, forecast 2024–2035). Pale blue band: model 95% UI. Hollow circles and whiskers: GBD 2023 estimates and 95% UI. Vertical lines: 2023 and 2030.

### Alagoas

Age-specific TB incidence rates

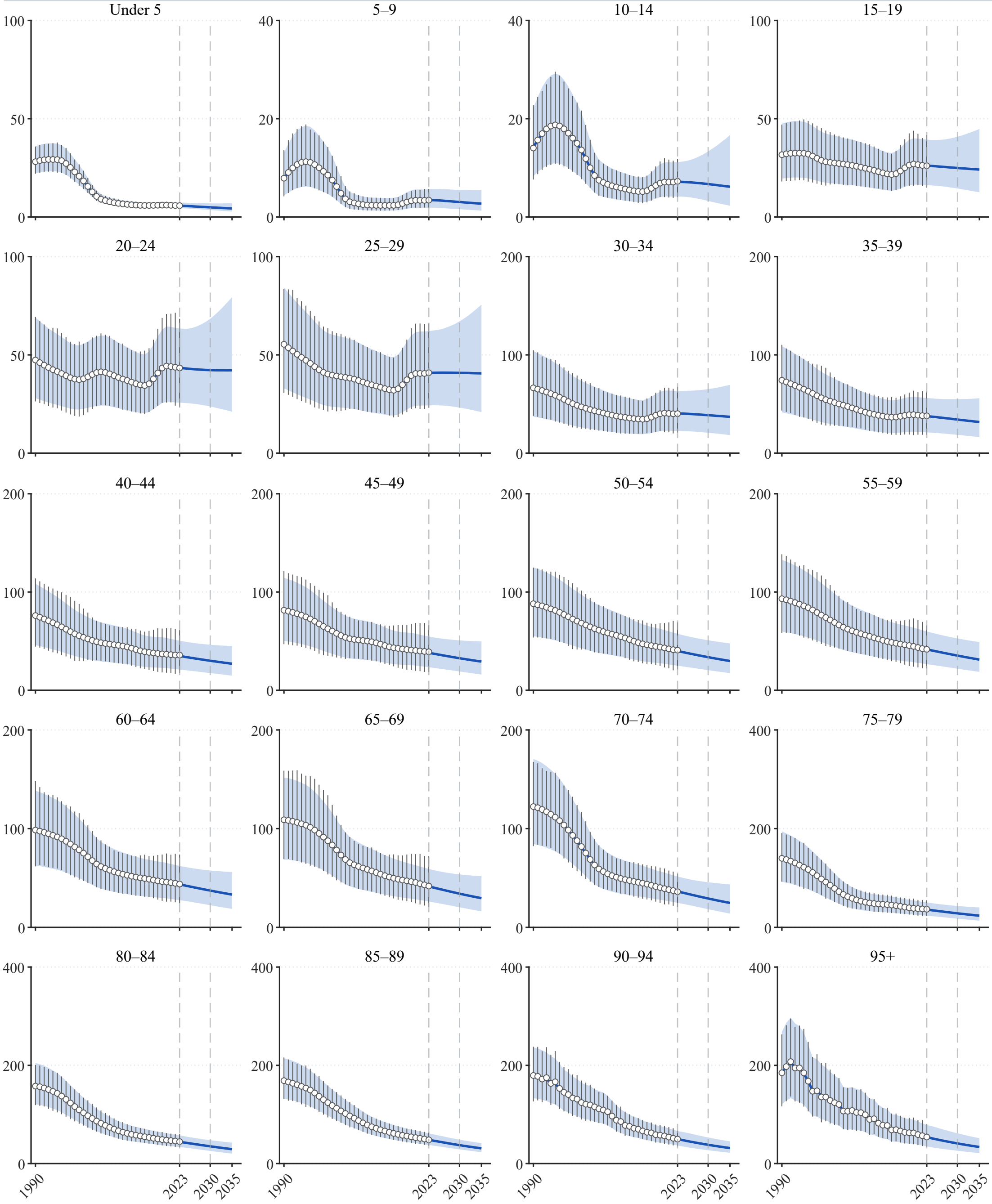


Incidence rates per 100,000 persons. Blue line: model median (fit 1990–2023, forecast 2024–2035). Pale blue band: model 95% UI. Hollow circles and whiskers: GBD 2023 estimates and 95% UI. Vertical lines: 2023 and 2030.

### Alagoas

Aggregate TB incidence indicators

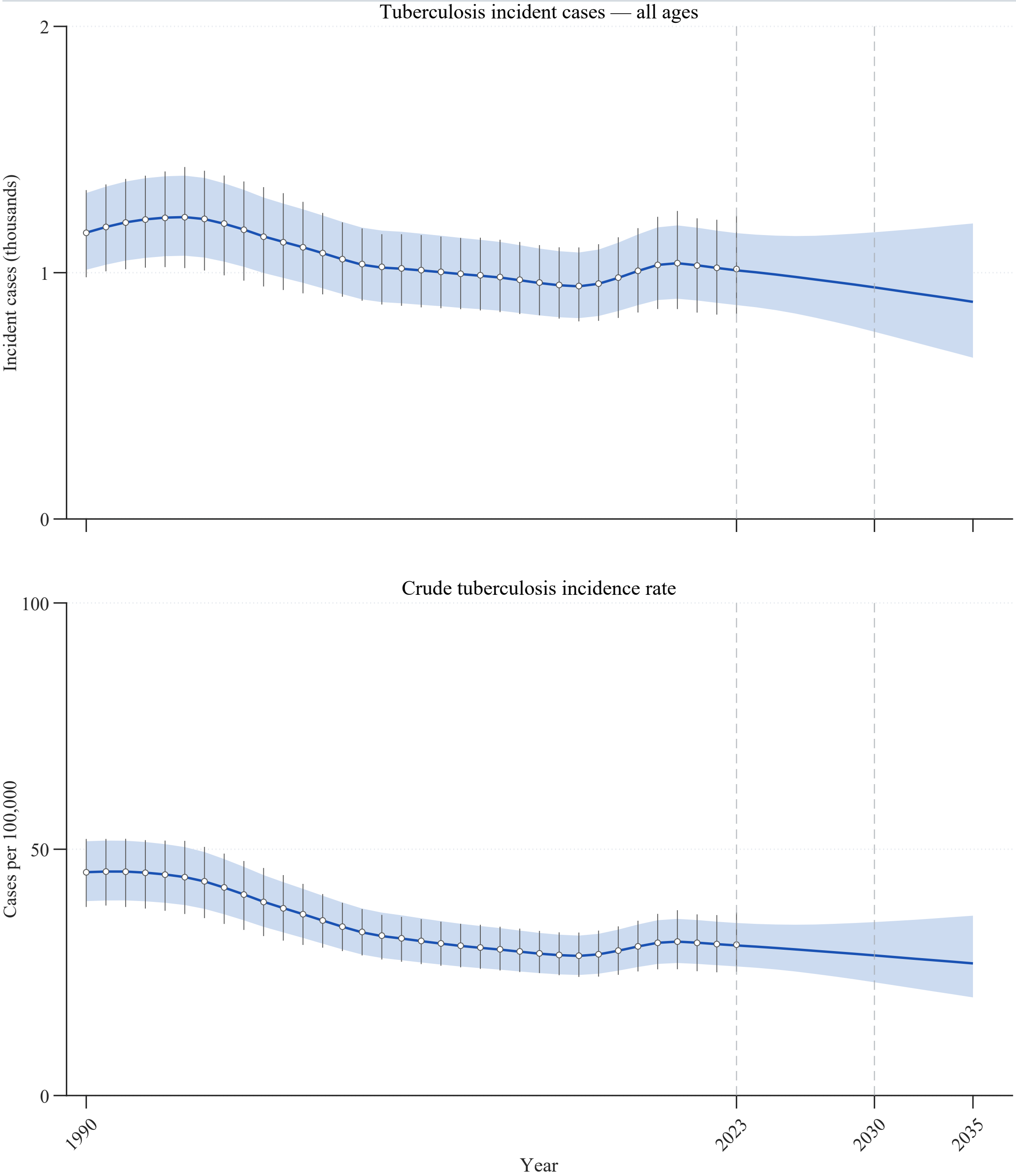


Incident cases (thousands) and crude rate per 100,000 persons. Blue line: model median (fit 1990–2023, forecast 2024–2035). Pale blue band: model 95% UI. Hollow circles and whiskers: GBD 2023 estimates and 95% UI. Vertical lines: 2023 and 2030.

### Bahia

Age-specific TB incidence rates

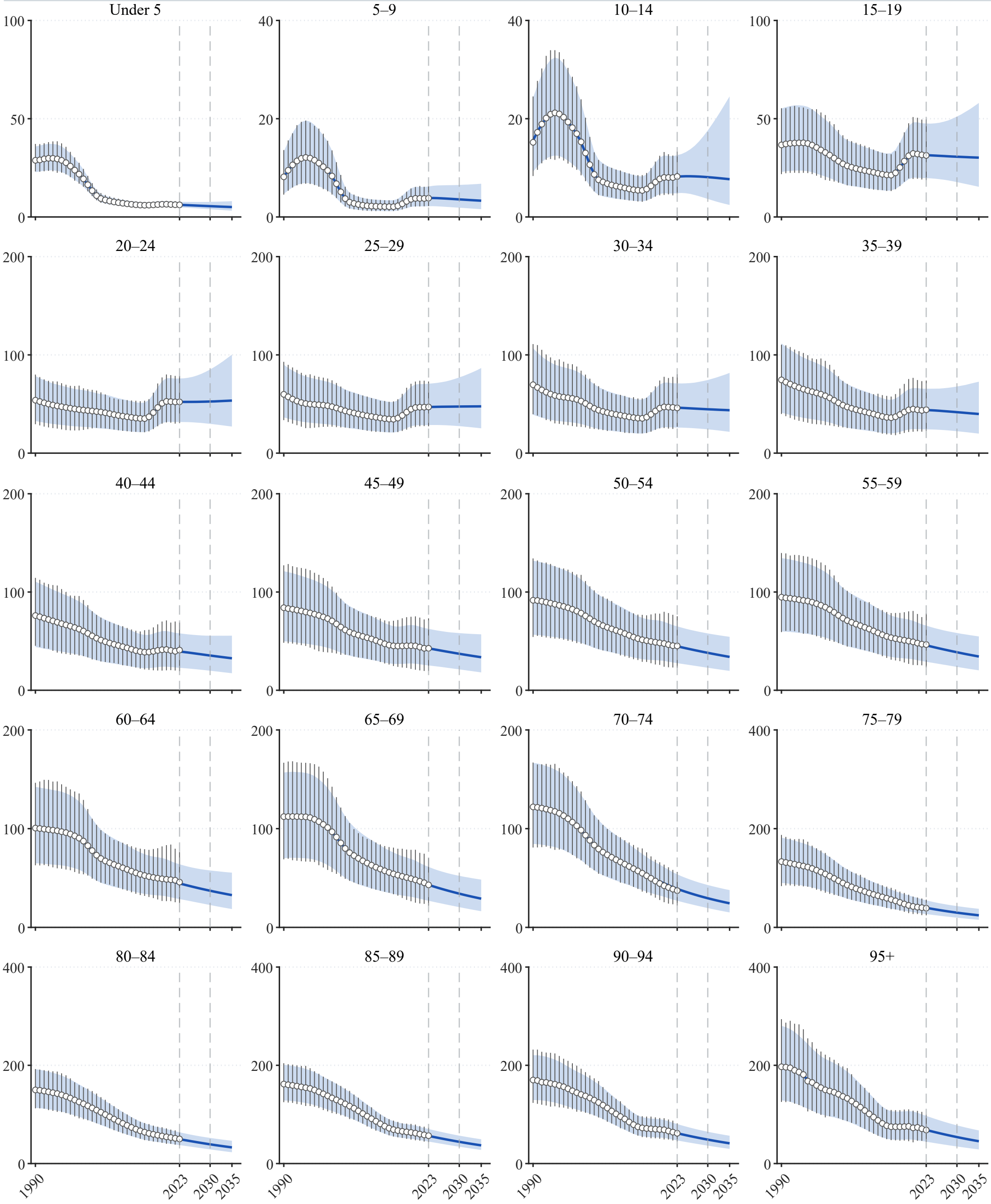



Incidence rates per 100,000 persons. Blue line: model median (fit 1990–2023, forecast 2024–2035). Pale blue band: model 95% UI. Hollow circles and whiskers: GBD 2023 estimates and 95% UI. Vertical lines: 2023 and 2030.

### Bahia

Aggregate TB incidence indicators

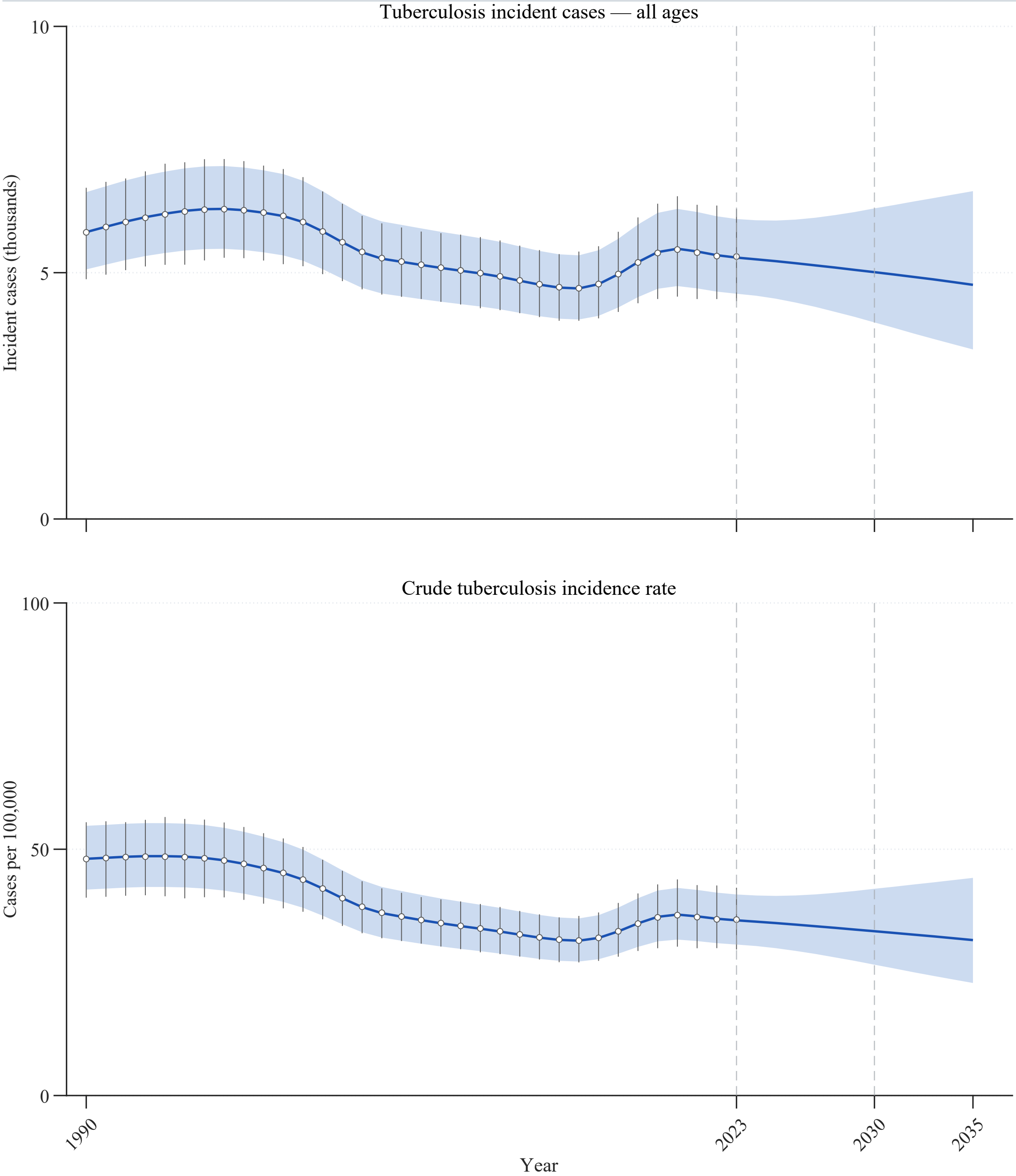



Incident cases (thousands) and crude rate per 100,000 persons. Blue line: model median (fit 1990–2023, forecast 2024–2035). Pale blue band: model 95% UI. Hollow circles and whiskers: GBD 2023 estimates and 95% UI. Vertical lines: 2023 and 2030.

### Ceará

Age-specific TB incidence rates

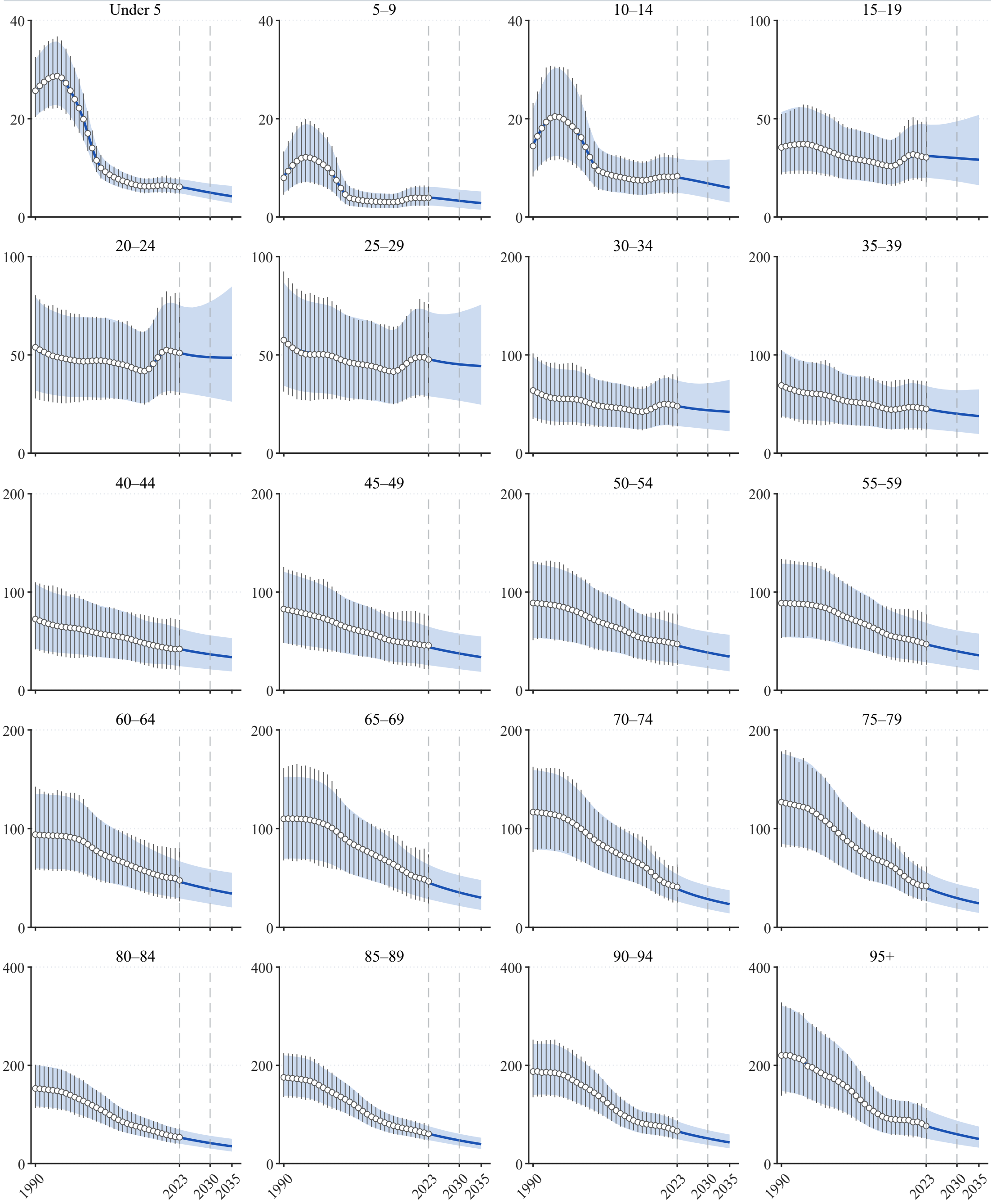



Incidence rates per 100,000 persons. Blue line: model median (fit 1990–2023, forecast 2024–2035). Pale blue band: model 95% UI. Hollow circles and whiskers: GBD 2023 estimates and 95% UI. Vertical lines: 2023 and 2030.

### Ceará

Aggregate TB incidence indicators

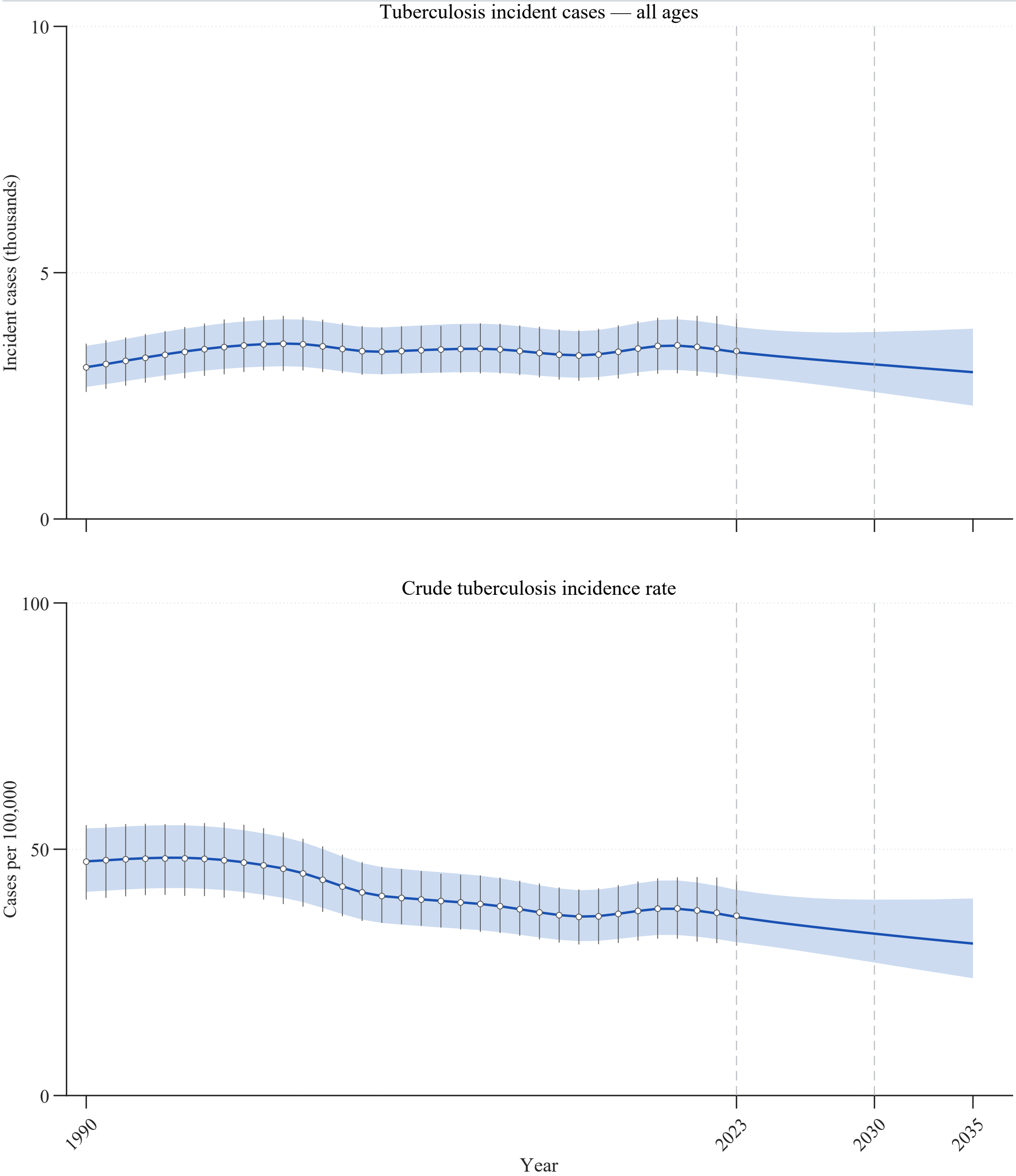


Incident cases (thousands) and crude rate per 100,000 persons. Blue line: model median (fit 1990–2023, forecast 2024–2035). Pale blue band: model 95% UI. Hollow circles and whiskers: GBD 2023 estimates and 95% UI. Vertical lines: 2023 and 2030.

### Maranhão

Age-specific TB incidence rates

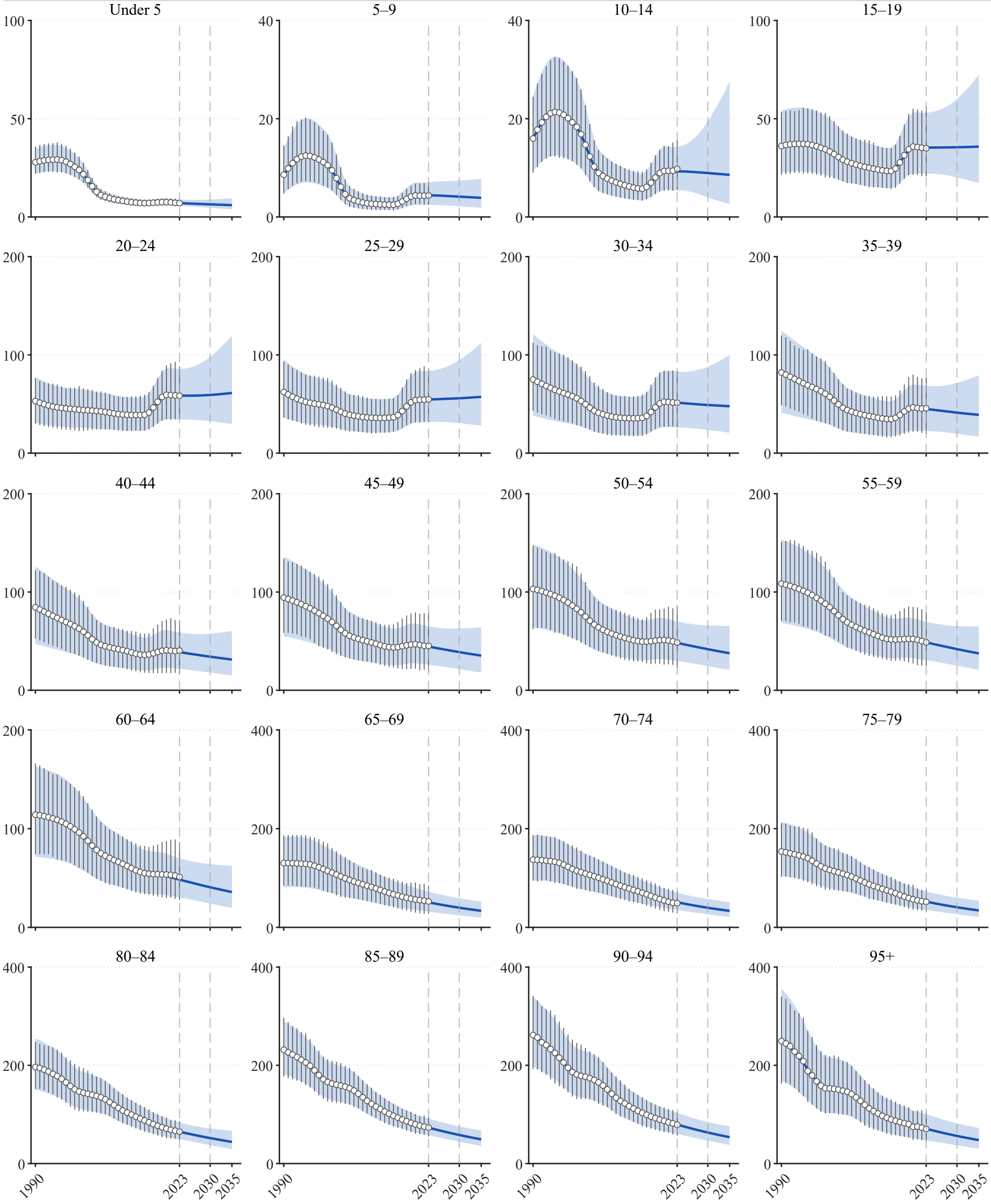



Incidence rates per 100,000 persons. Blue line: model median (fit 1990–2023, forecast 2024–2035). Pale blue band: model 95% UI. Hollow circles and whiskers: GBD 2023 estimates and 95% UI. Vertical lines: 2023 and 2030.

### Maranhão

Aggregate TB incidence indicators

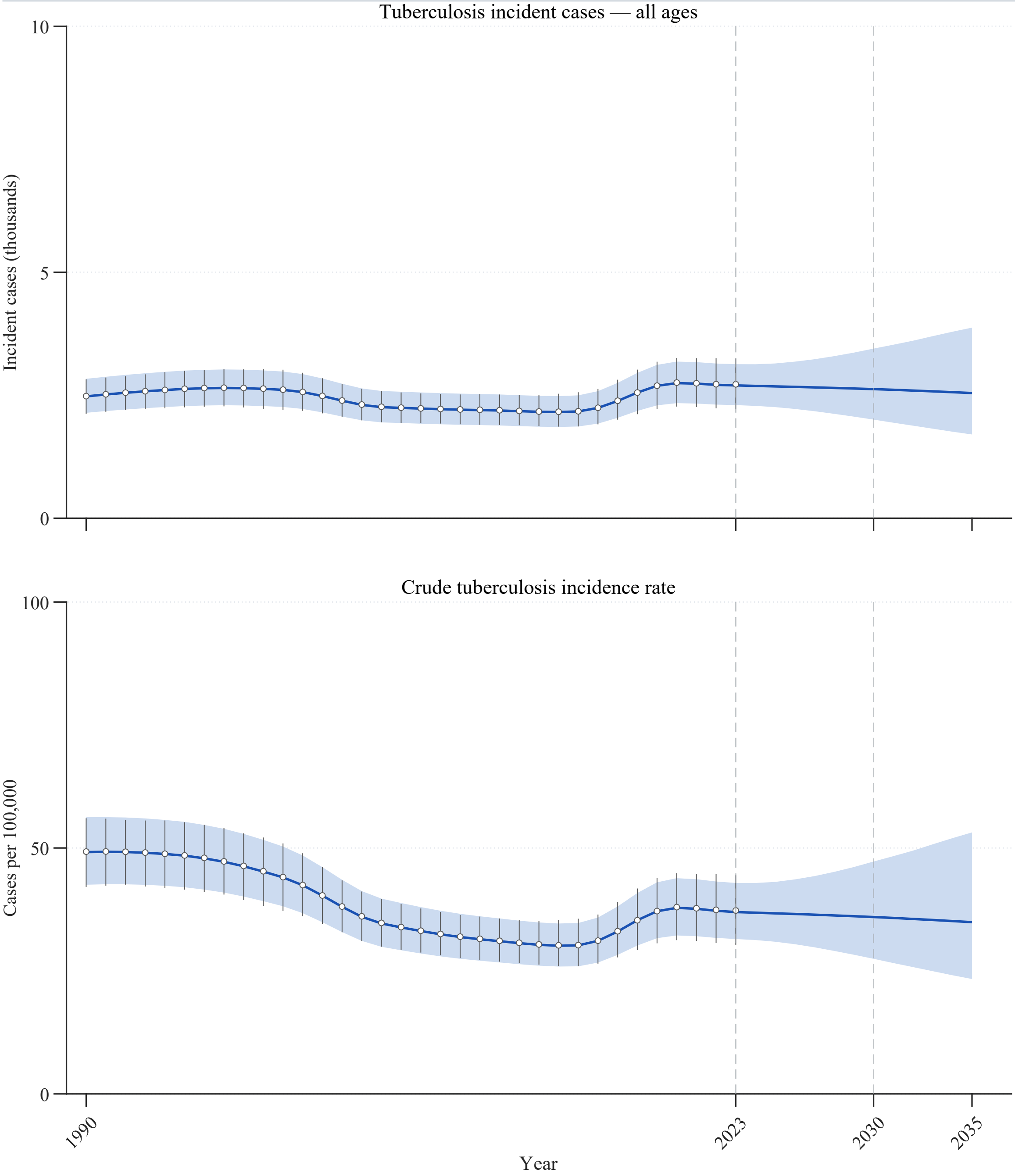



Incident cases (thousands) and crude rate per 100,000 persons. Blue line: model median (fit 1990–2023, forecast 2024–2035). Pale blue band: model 95% UI. Hollow circles and whiskers: GBD 2023 estimates and 95% UI. Vertical lines: 2023 and 2030.

### Paraíba

Age-specific TB incidence rates

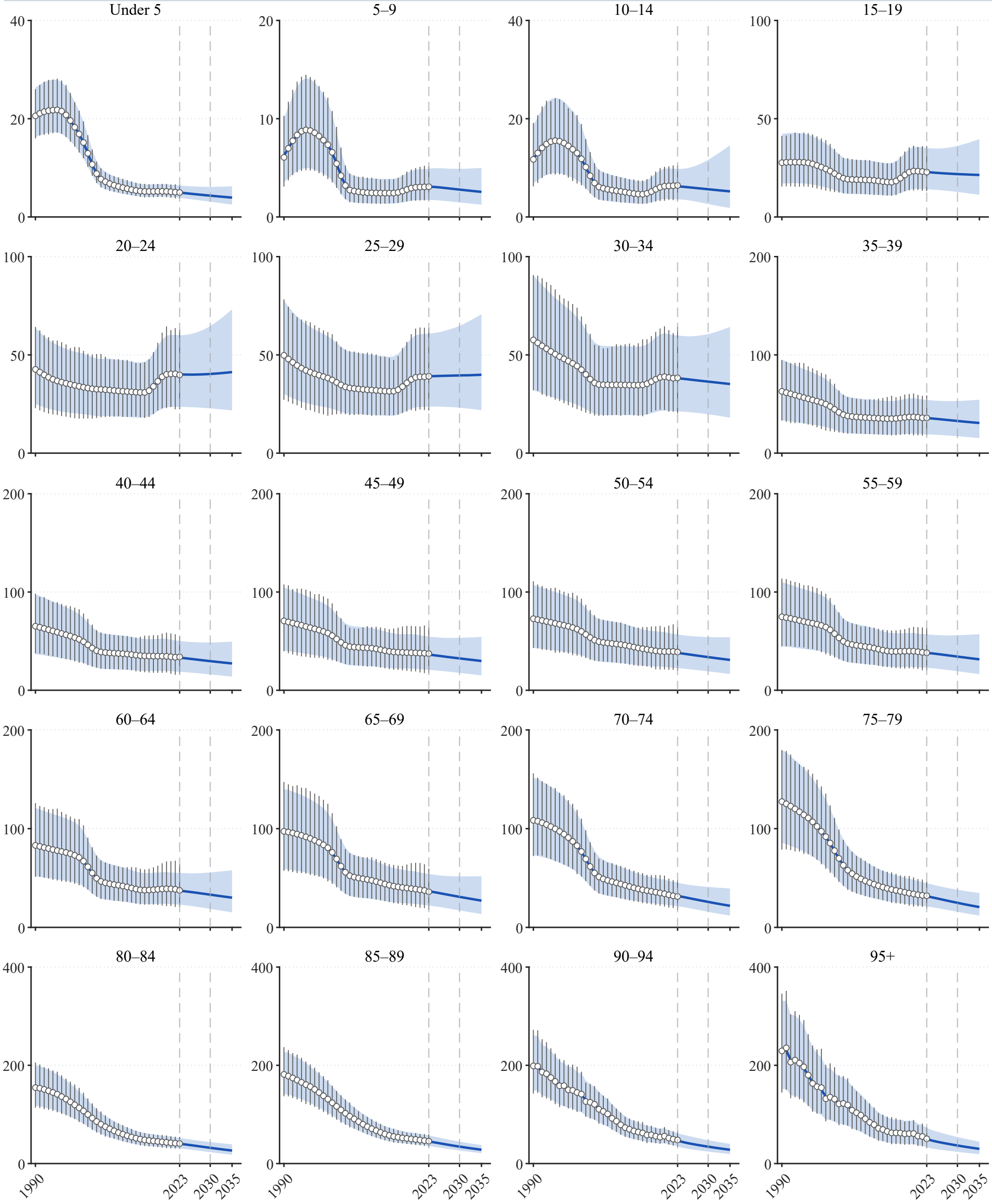


Incidence rates per 100,000 persons. Blue line: model median (fit 1990–2023, forecast 2024–2035). Pale blue band: model 95% UI. Hollow circles and whiskers: GBD 2023 estimates and 95% UI. Vertical lines: 2023 and 2030.

### Paraíba

Aggregate TB incidence indicators

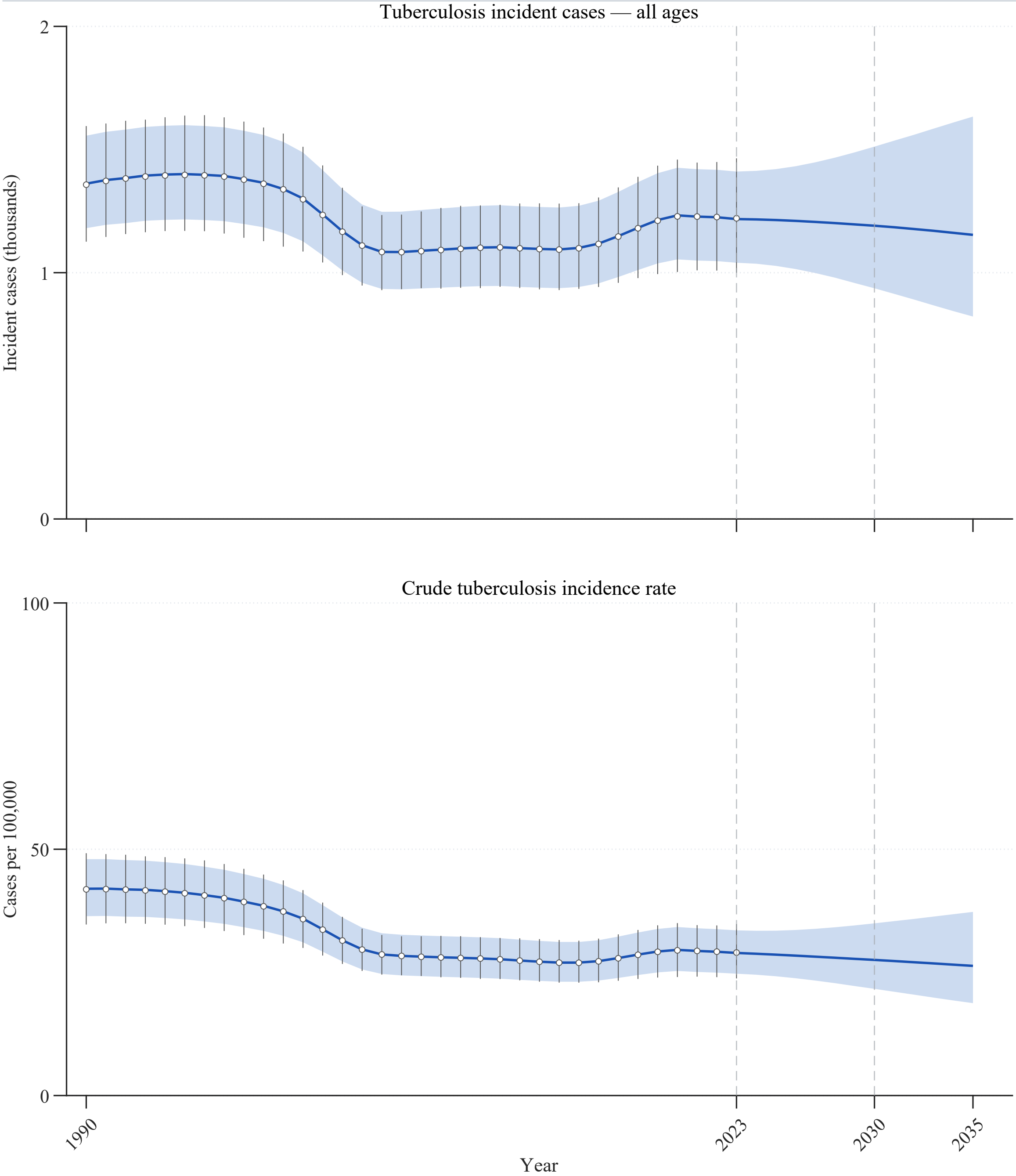



Incident cases (thousands) and crude rate per 100,000 persons. Blue line: model median (fit 1990–2023, forecast 2024–2035). Pale blue band: model 95% UI. Hollow circles and whiskers: GBD 2023 estimates and 95% UI. Vertical lines: 2023 and 2030.

### Pernambuco

Age-specific TB incidence rates

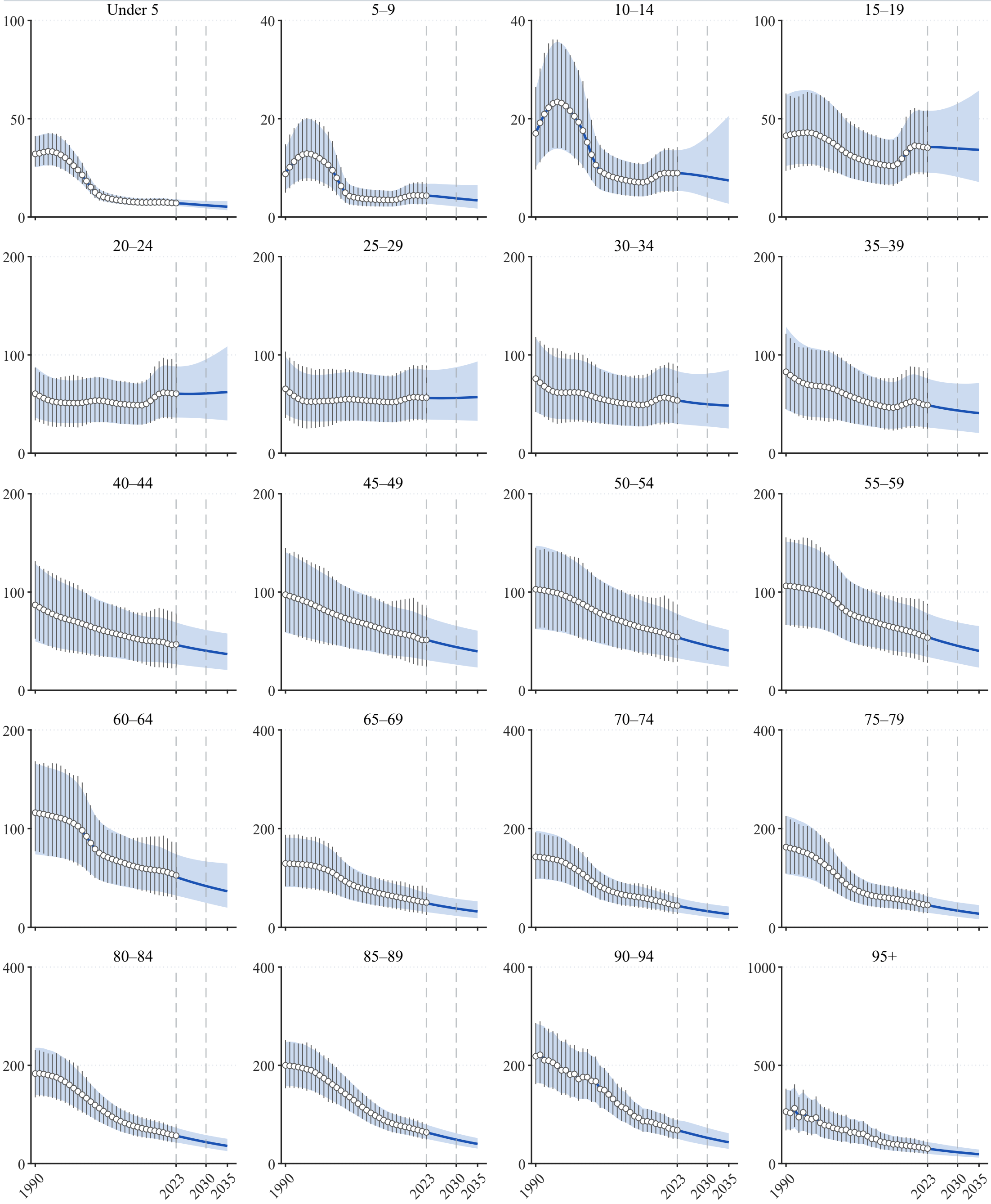


Incidence rates per 100,000 persons. Blue line: model median (fit 1990–2023, forecast 2024–2035). Pale blue band: model 95% UI. Hollow circles and whiskers: GBD 2023 estimates and 95% UI. Vertical lines: 2023 and 2030.

### Pernambuco

Aggregate TB incidence indicators

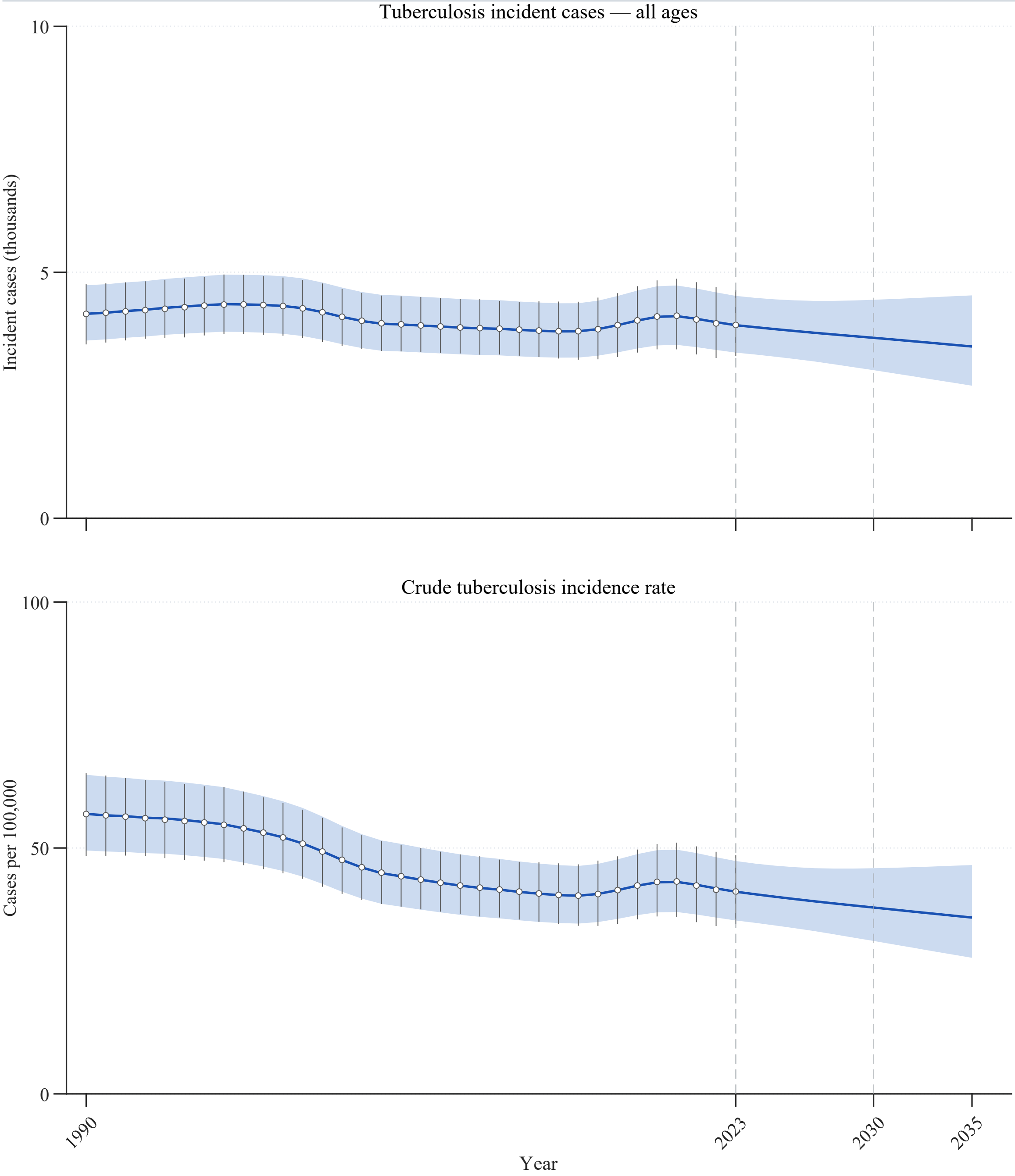


Incident cases (thousands) and crude rate per 100,000 persons. Blue line: model median (fit 1990–2023, forecast 2024–2035). Pale blue band: model 95% UI. Hollow circles and whiskers: GBD 2023 estimates and 95% UI. Vertical lines: 2023 and 2030.

### Piauí

Age-specific TB incidence rates

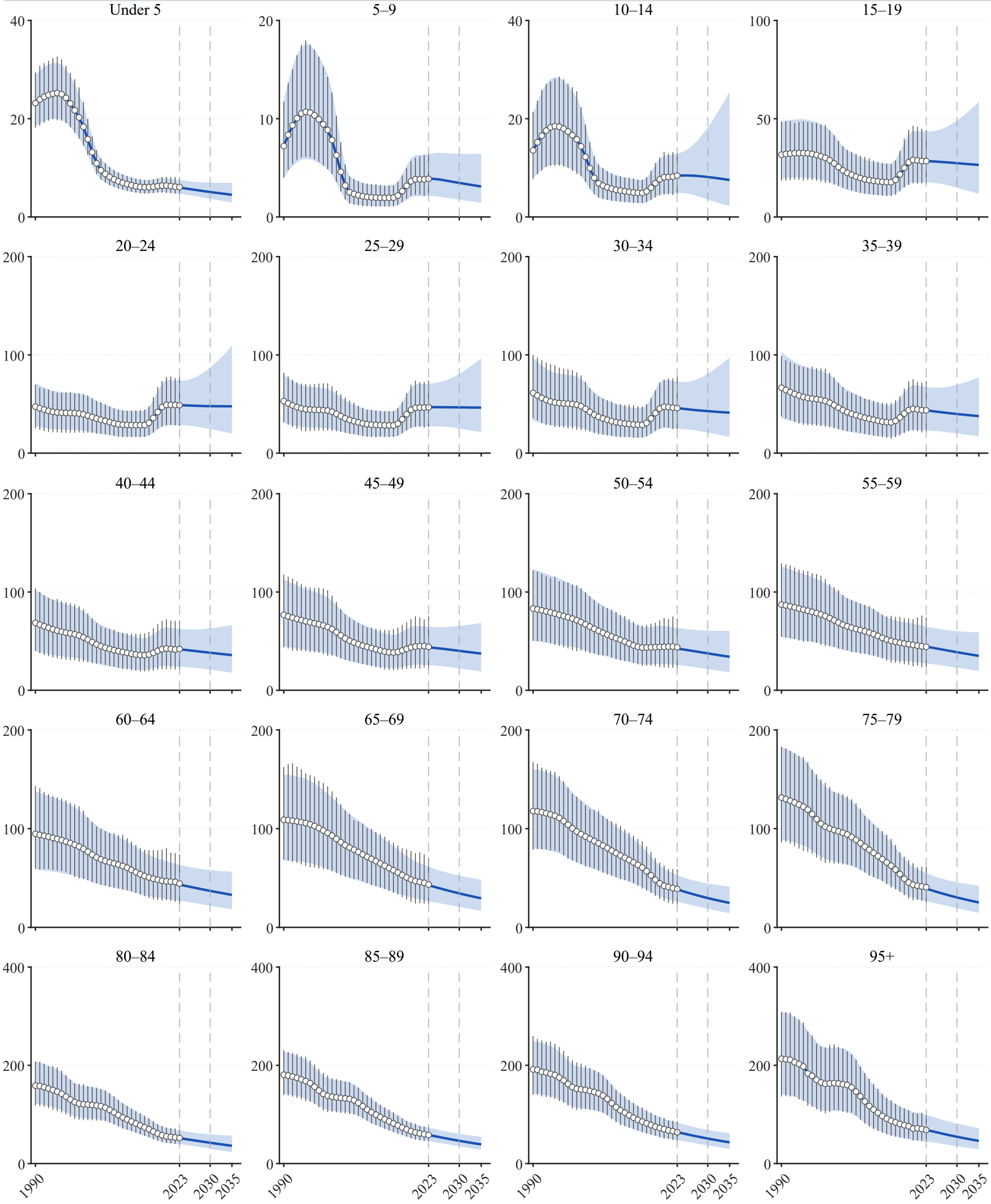


Incidence rates per 100,000 persons. Blue line: model median (fit 1990–2023, forecast 2024–2035). Pale blue band: model 95% UI. Hollow circles and whiskers: GBD 2023 estimates and 95% UI. Vertical lines: 2023 and 2030.

### Piauí

Aggregate TB incidence indicators

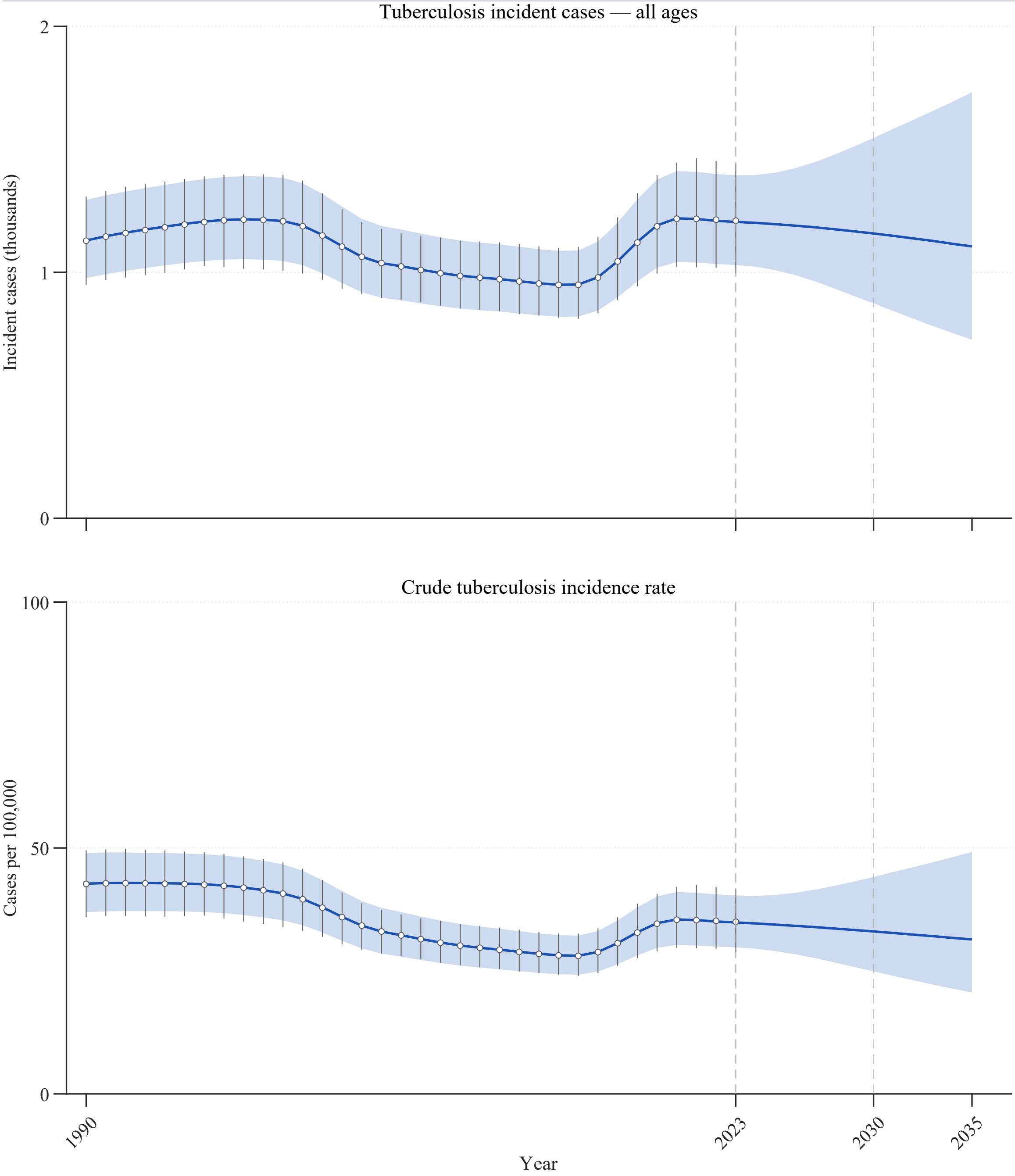


Incident cases (thousands) and crude rate per 100,000 persons. Blue line: model median (fit 1990–2023, forecast 2024–2035). Pale blue band: model 95% UI. Hollow circles and whiskers: GBD 2023 estimates and 95% UI. Vertical lines: 2023 and 2030.

### Rio Grande do Norte

Age-specific TB incidence rates

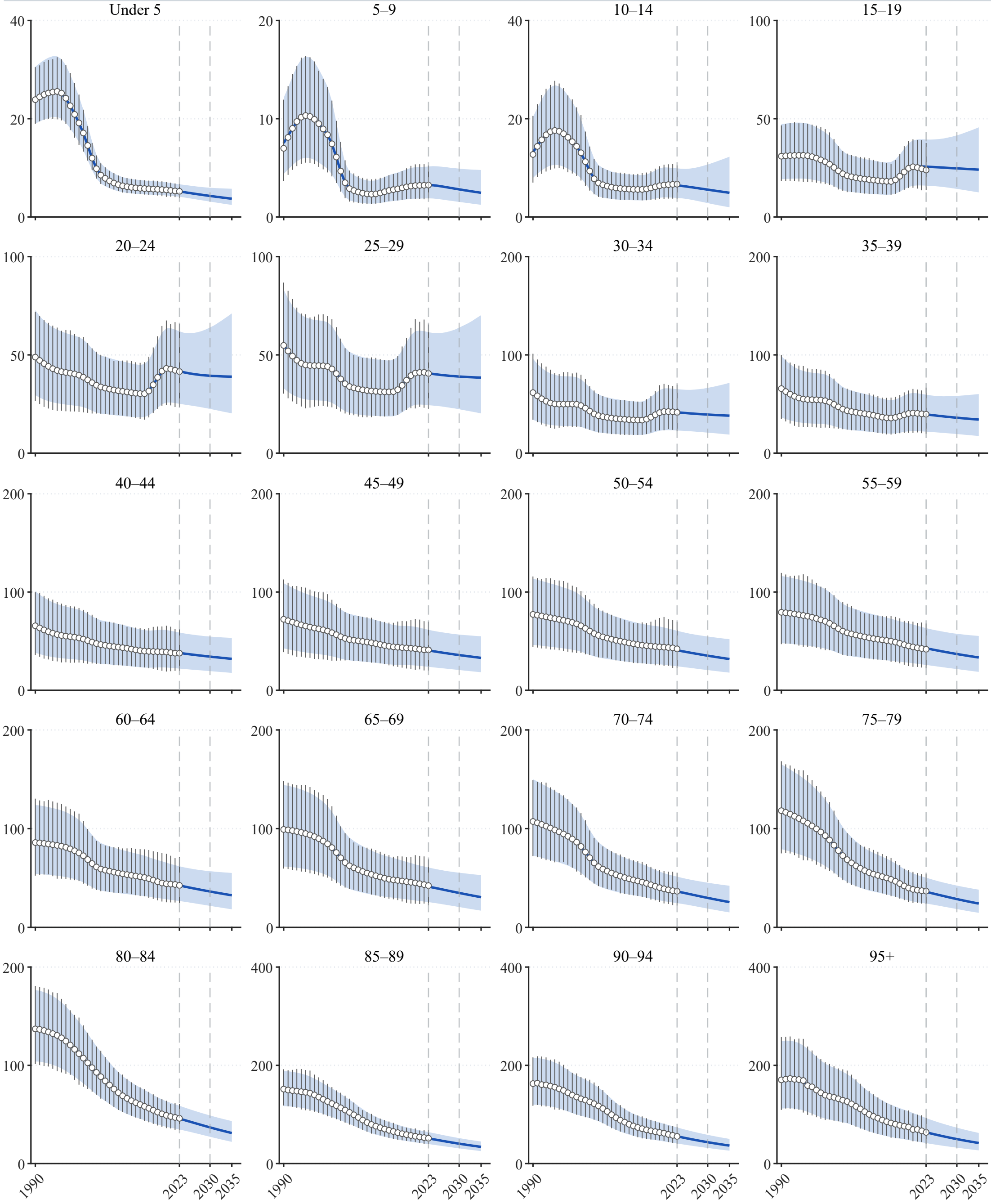


Incidence rates per 100,000 persons. Blue line: model median (fit 1990–2023, forecast 2024–2035). Pale blue band: model 95% UI. Hollow circles and whiskers: GBD 2023 estimates and 95% UI. Vertical lines: 2023 and 2030.

### Rio Grande do Norte

Aggregate TB incidence indicators

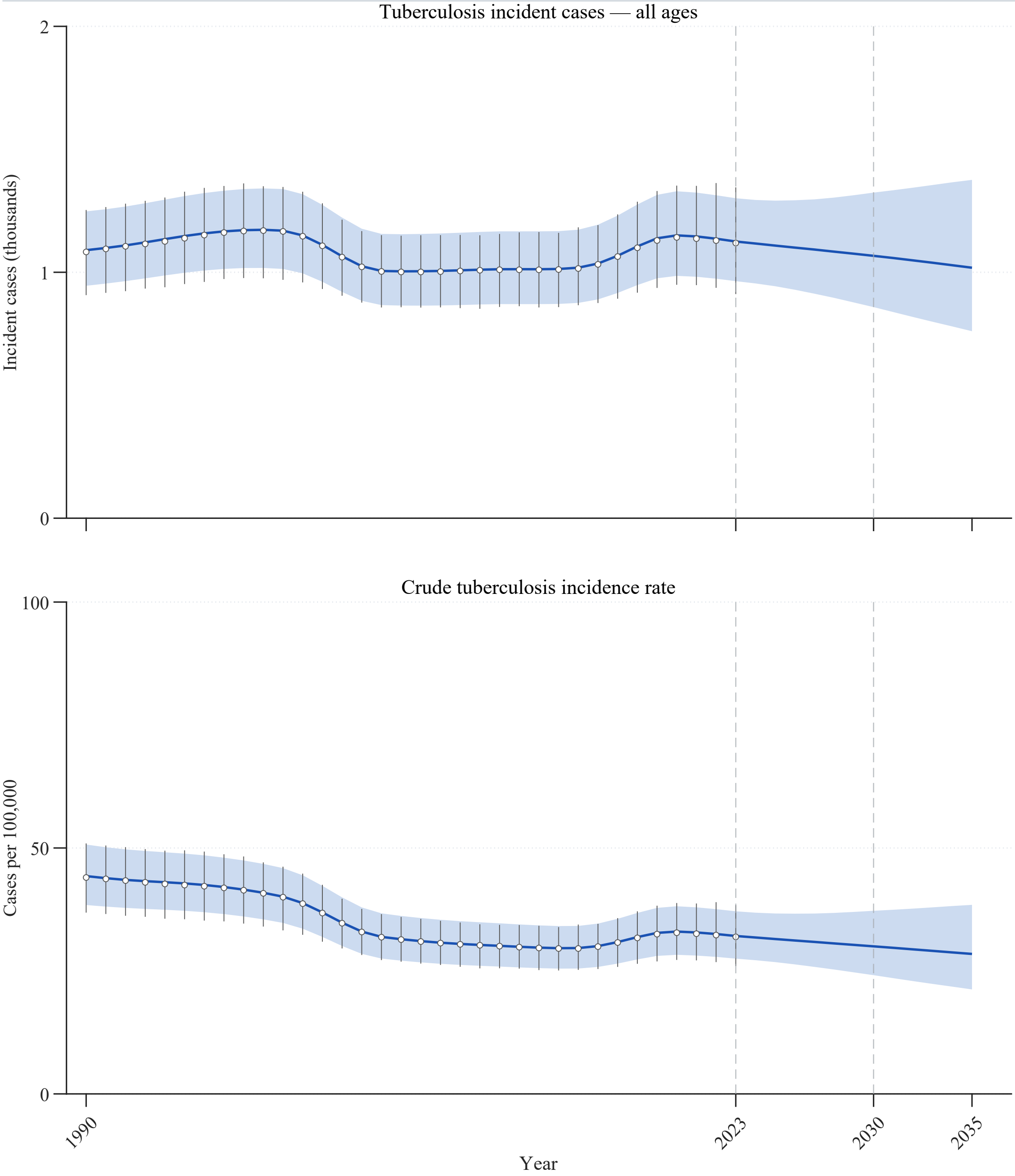


Incident cases (thousands) and crude rate per 100,000 persons. Blue line: model median (fit 1990–2023, forecast 2024–2035). Pale blue band: model 95% UI. Hollow circles and whiskers: GBD 2023 estimates and 95% UI. Vertical lines: 2023 and 2030.

### Sergipe

Age-specific TB incidence rates

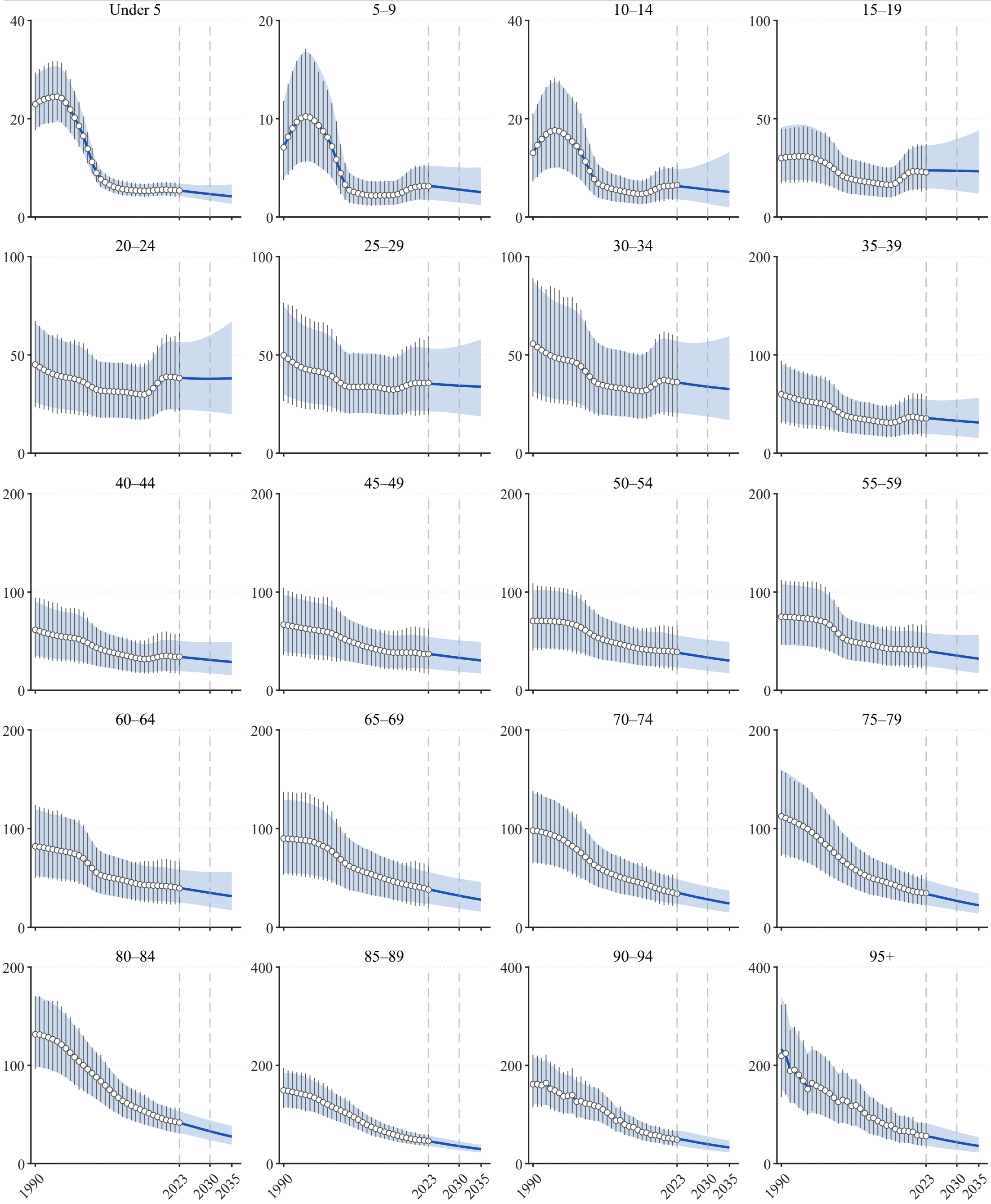


Incidence rates per 100,000 persons. Blue line: model median (fit 1990–2023, forecast 2024–2035). Pale blue band: model 95% UI. Hollow circles and whiskers: GBD 2023 estimates and 95% UI. Vertical lines: 2023 and 2030.

### Sergipe

Aggregate TB incidence indicators

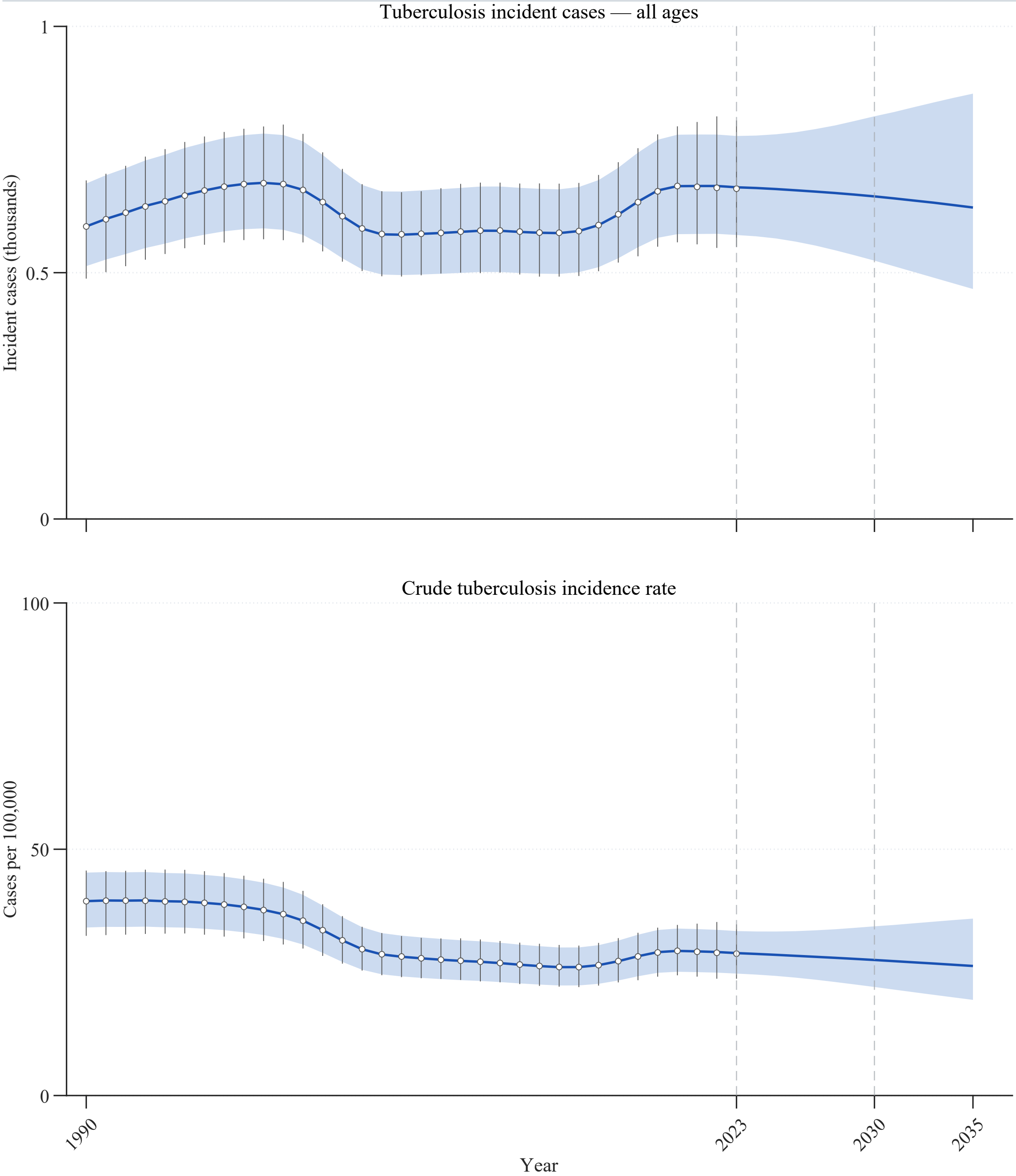



Incident cases (thousands) and crude rate per 100,000 persons. Blue line: model median (fit 1990–2023, forecast 2024–2035). Pale blue band: model 95% UI. Hollow circles and whiskers: GBD 2023 estimates and 95% UI. Vertical lines: 2023 and 2030.

### Central-West

Age-specific TB incidence rates

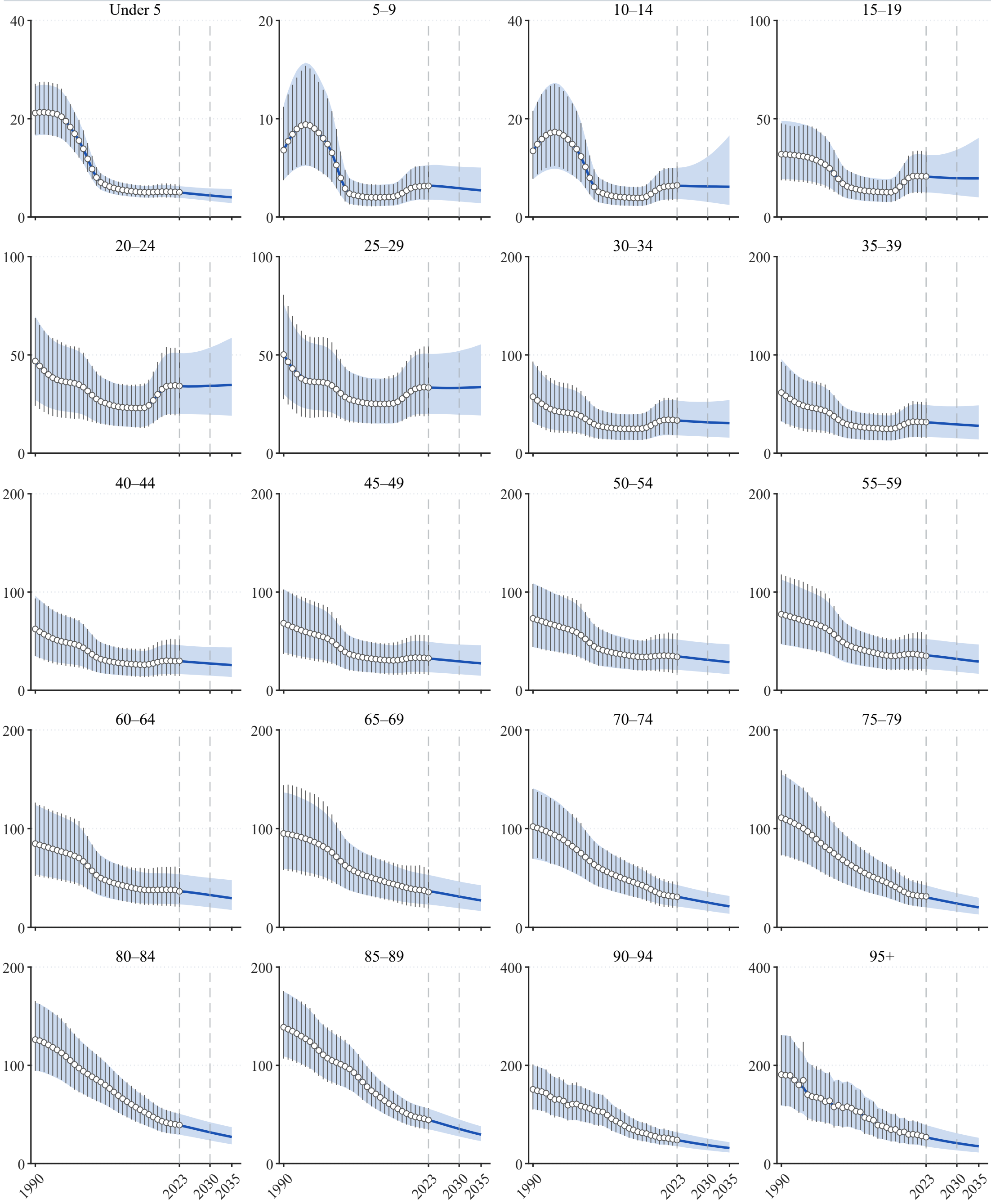


Incidence rates per 100,000 persons. Blue line: model median (fit 1990–2023, forecast 2024–2035). Pale blue band: model 95% UI. Hollow circles and whiskers: GBD 2023 estimates and 95% UI. Vertical lines: 2023 and 2030.

### Central-West

Aggregate TB incidence indicators

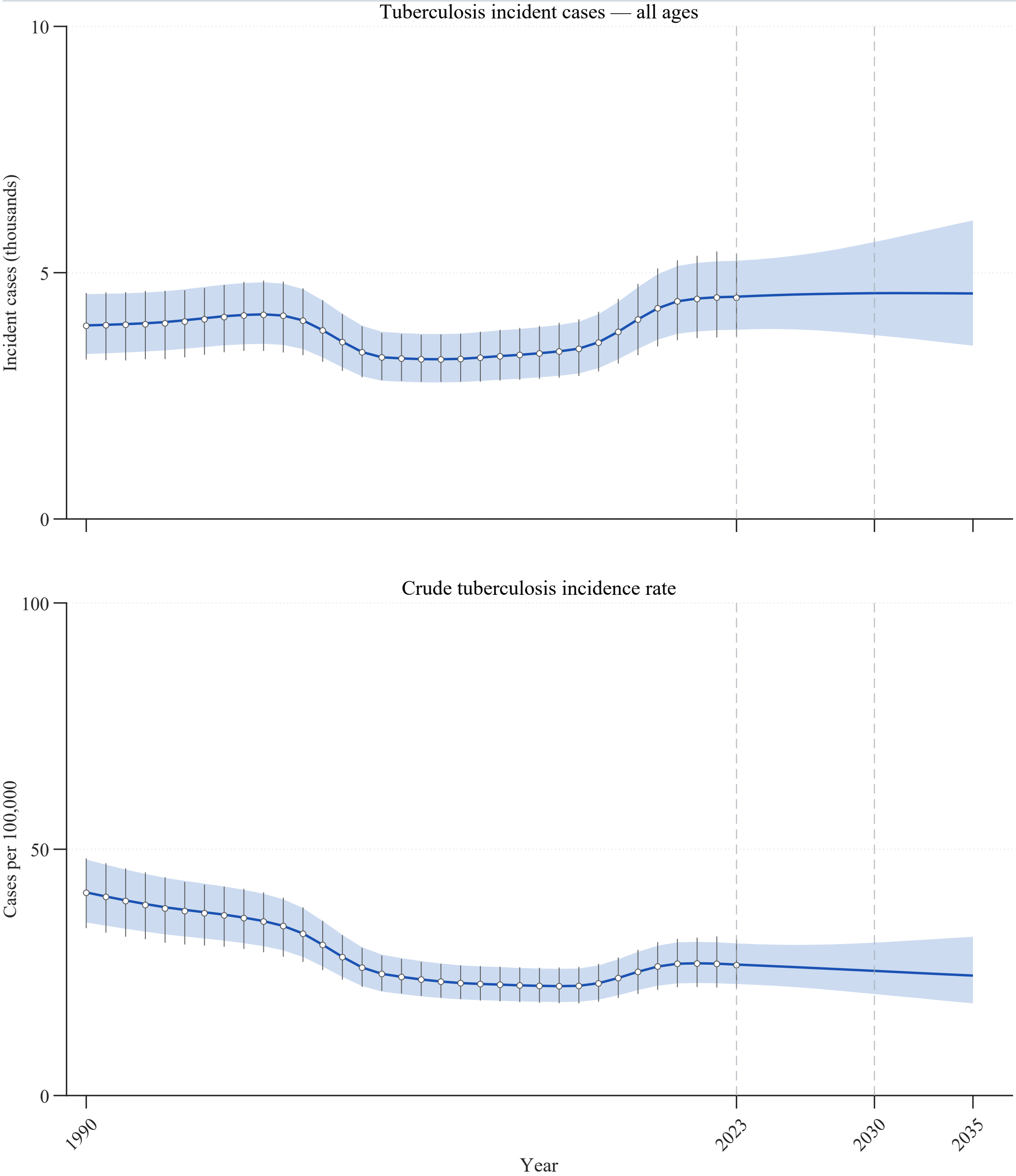


Incident cases (thousands) and crude rate per 100,000 persons. Blue line: model median (fit 1990–2023, forecast 2024–2035). Pale blue band: model 95% UI. Hollow circles and whiskers: GBD 2023 estimates and 95% UI. Vertical lines: 2023 and 2030.

### Federal District

Age-specific TB incidence rates

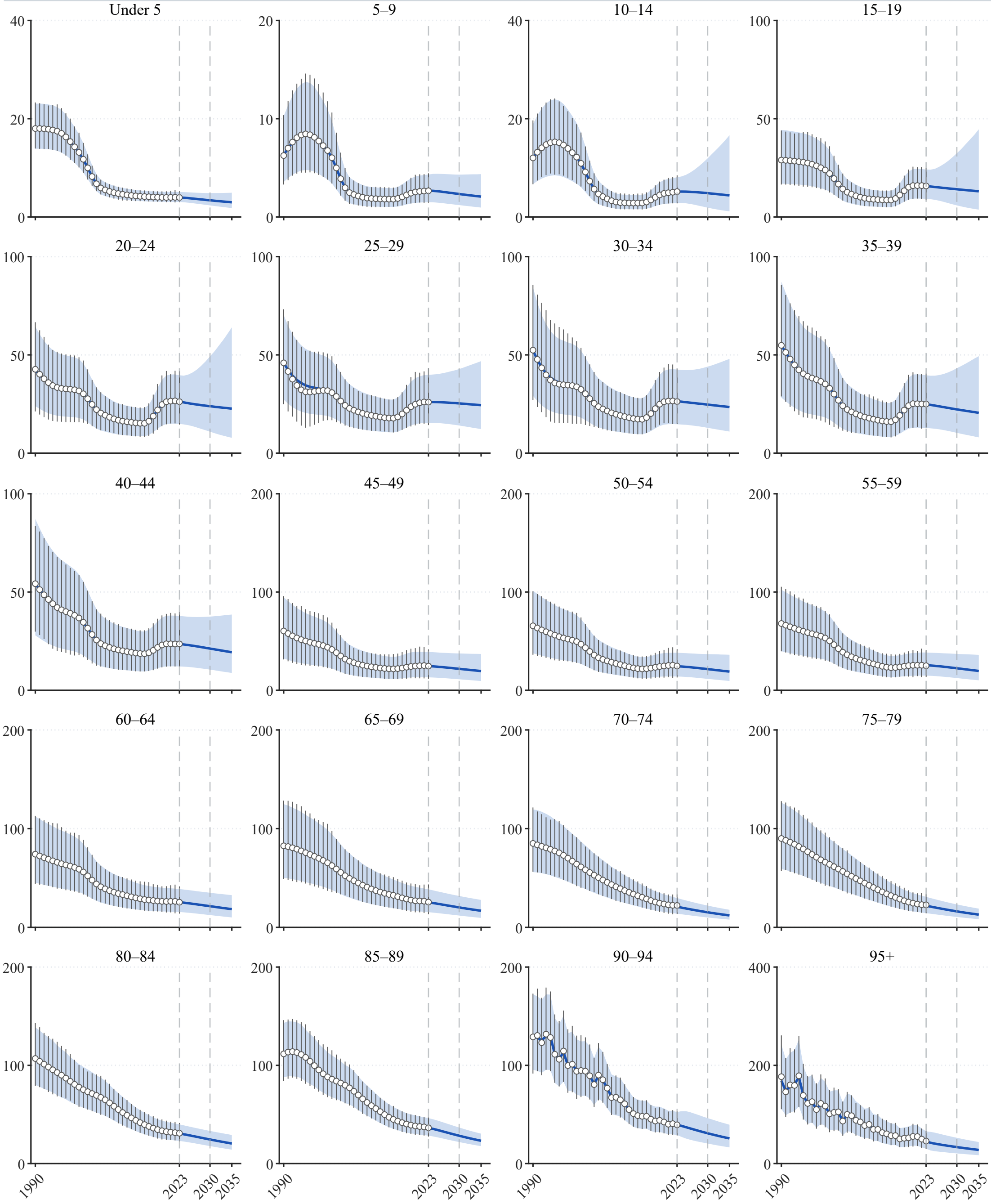


Incidence rates per 100,000 persons. Blue line: model median (fit 1990–2023, forecast 2024–2035). Pale blue band: model 95% UI. Hollow circles and whiskers: GBD 2023 estimates and 95% UI. Vertical lines: 2023 and 2030.

### Federal District

Aggregate TB incidence indicators

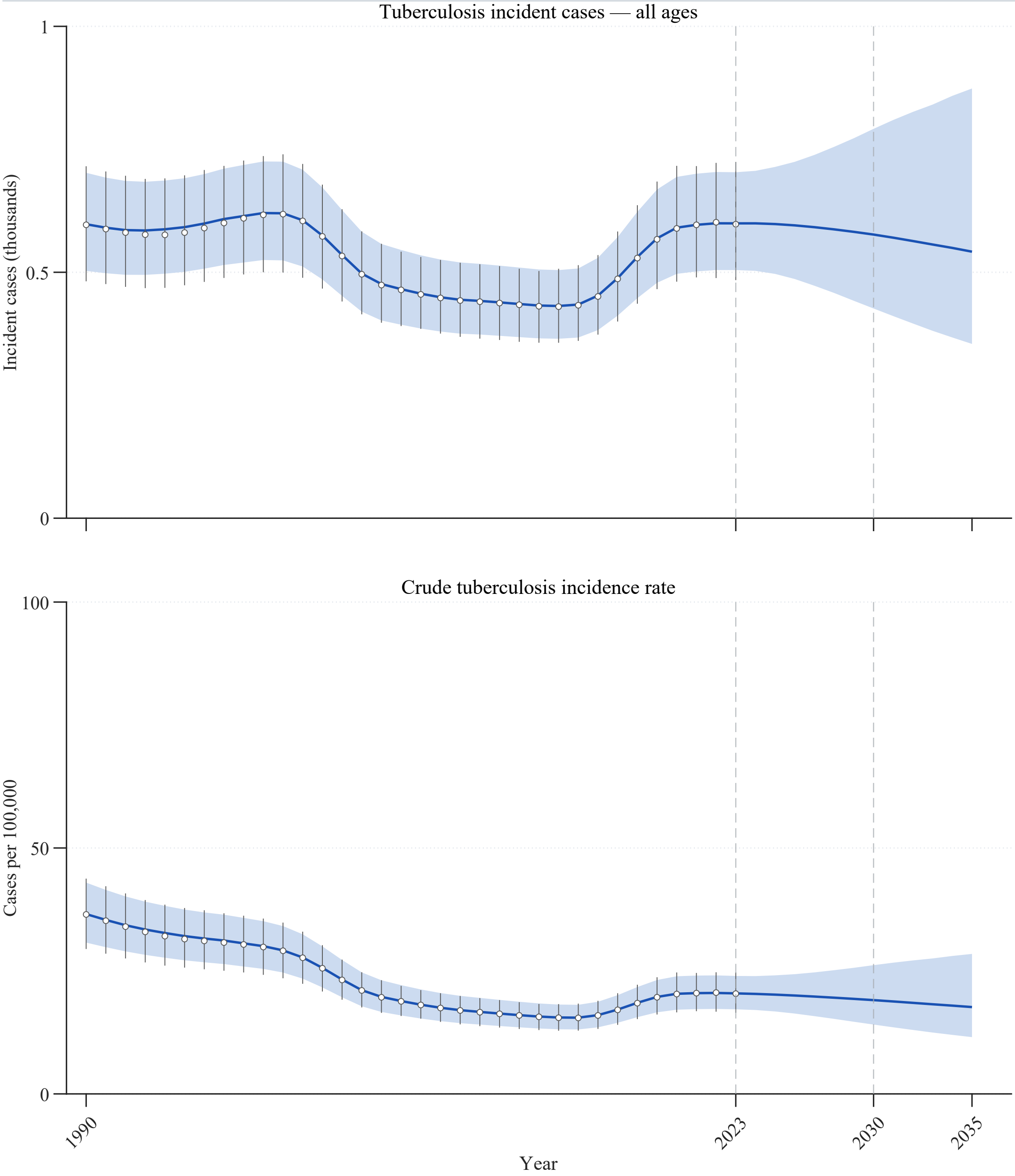



Incident cases (thousands) and crude rate per 100,000 persons. Blue line: model median (fit 1990–2023, forecast 2024–2035). Pale blue band: model 95% UI. Hollow circles and whiskers: GBD 2023 estimates and 95% UI. Vertical lines: 2023 and 2030.

### Goiás

Age-specific TB incidence rates

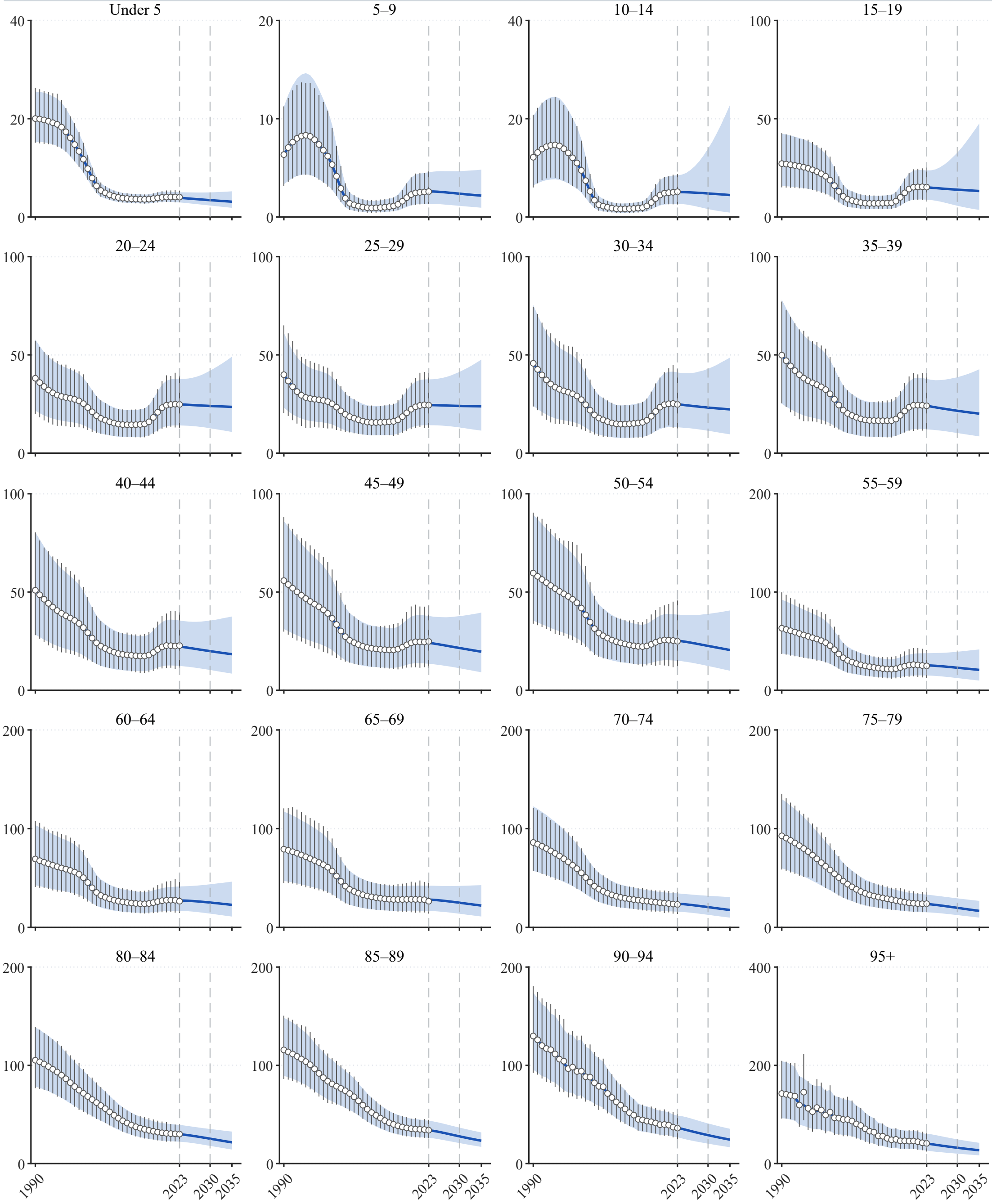



Incidence rates per 100,000 persons. Blue line: model median (fit 1990–2023, forecast 2024–2035). Pale blue band: model 95% UI. Hollow circles and whiskers: GBD 2023 estimates and 95% UI. Vertical lines: 2023 and 2030.

### Goiás

Aggregate TB incidence indicators

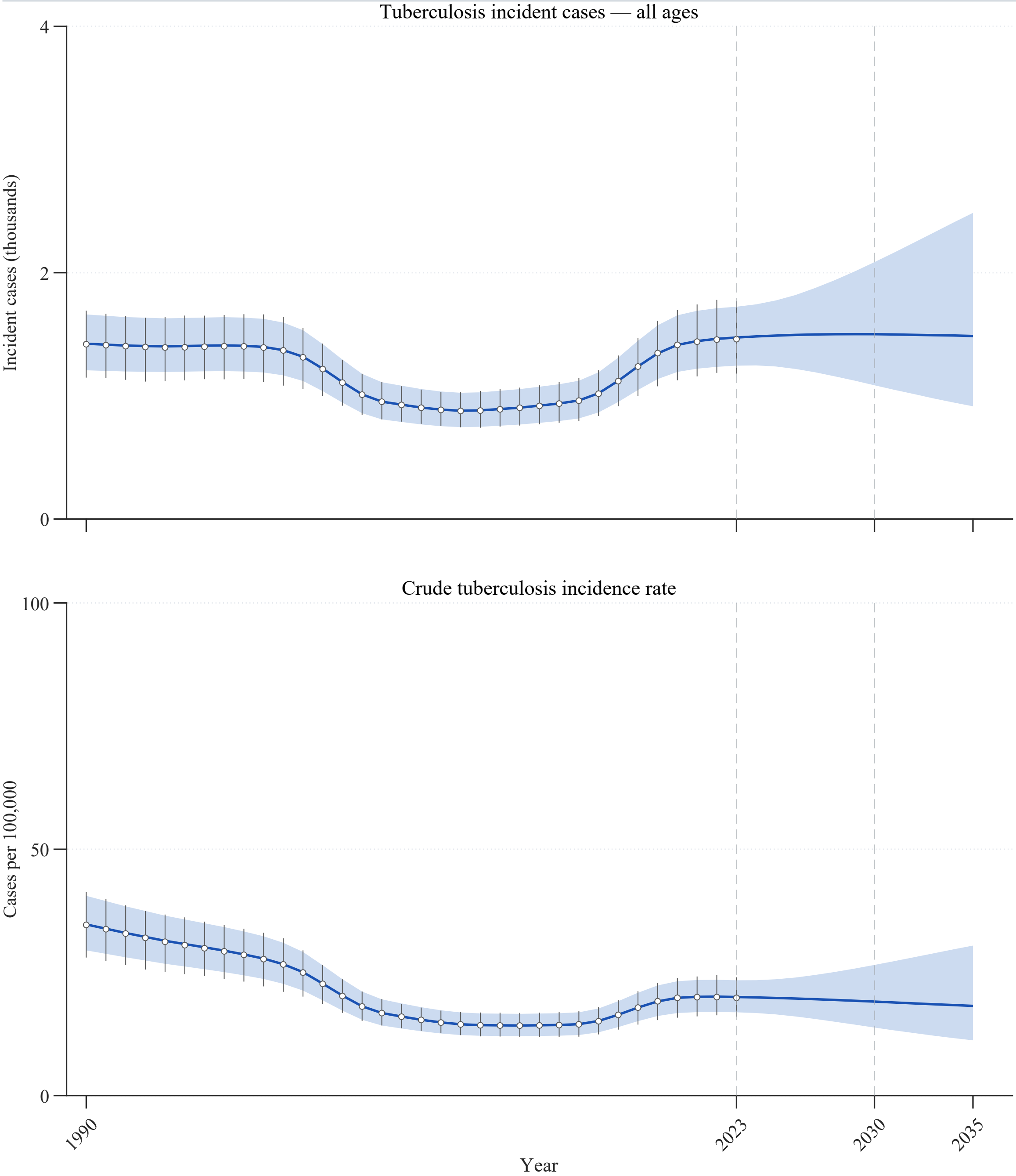


Incident cases (thousands) and crude rate per 100,000 persons. Blue line: model median (fit 1990–2023, forecast 2024–2035). Pale blue band: model 95% UI. Hollow circles and whiskers: GBD 2023 estimates and 95% UI. Vertical lines: 2023 and 2030.

### Mato Grosso

Age-specific TB incidence rates

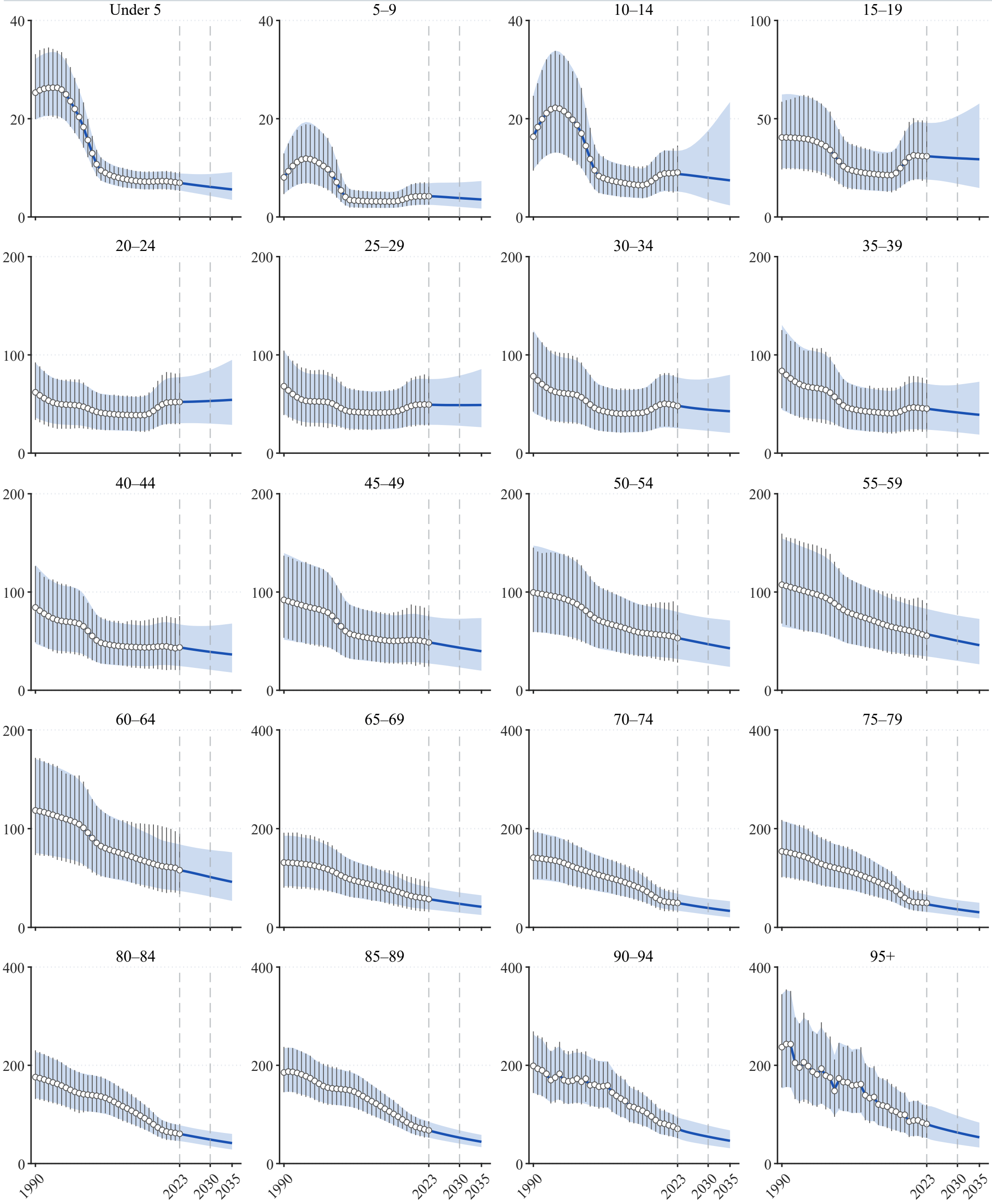


Incidence rates per 100,000 persons. Blue line: model median (fit 1990–2023, forecast 2024–2035). Pale blue band: model 95% UI. Hollow circles and whiskers: GBD 2023 estimates and 95% UI. Vertical lines: 2023 and 2030.

### Mato Grosso

Aggregate TB incidence indicators

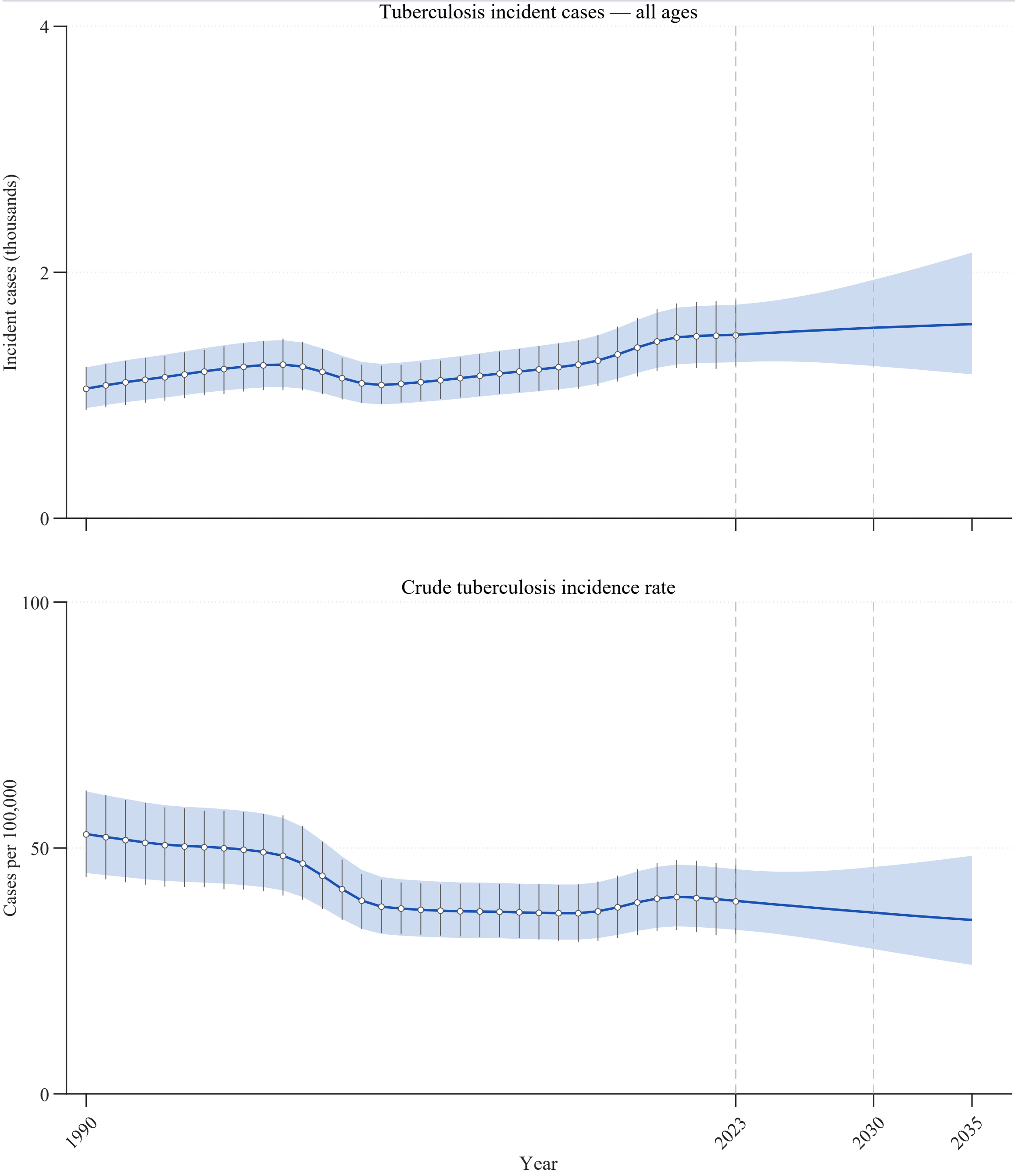



Incident cases (thousands) and crude rate per 100,000 persons. Blue line: model median (fit 1990–2023, forecast 2024–2035). Pale blue band: model 95% UI. Hollow circles and whiskers: GBD 2023 estimates and 95% UI. Vertical lines: 2023 and 2030.

### Mato Grosso do Sul

Age-specific TB incidence rates

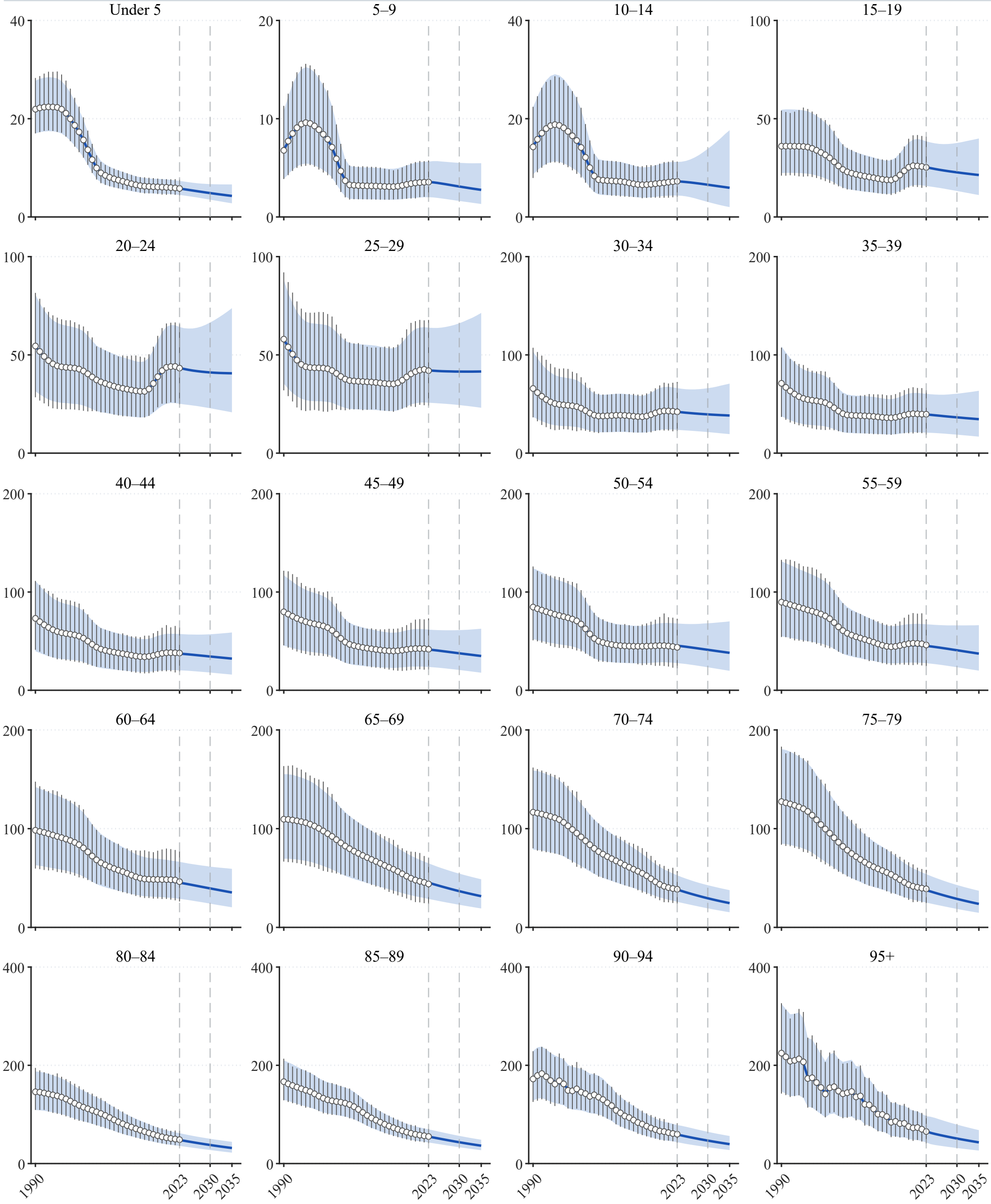


Incidence rates per 100,000 persons. Blue line: model median (fit 1990–2023, forecast 2024–2035). Pale blue band: model 95% UI. Hollow circles and whiskers: GBD 2023 estimates and 95% UI. Vertical lines: 2023 and 2030.

### Mato Grosso do Sul

Aggregate TB incidence indicators

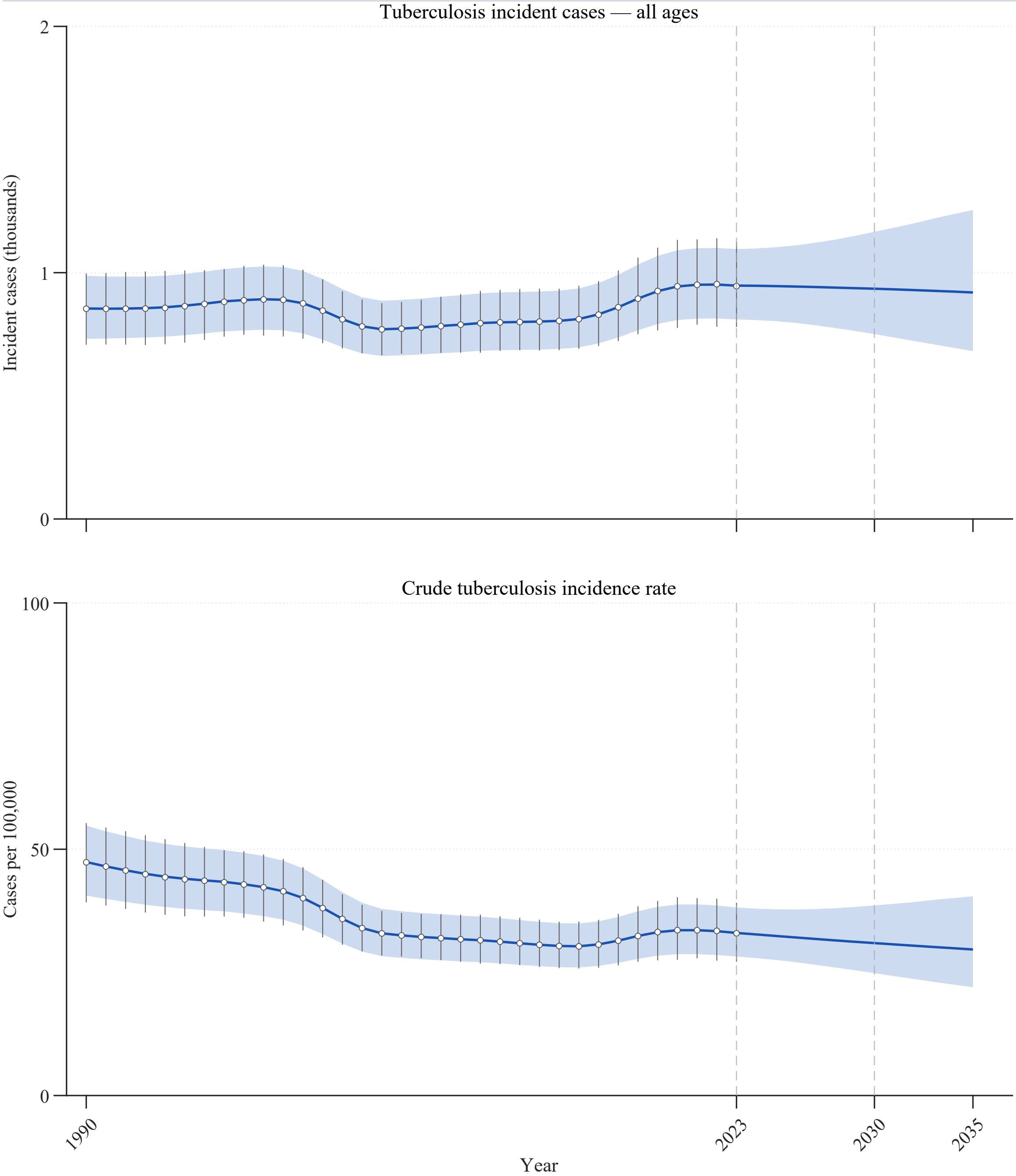


Incident cases (thousands) and crude rate per 100,000 persons. Blue line: model median (fit 1990–2023, forecast 2024–2035). Pale blue band: model 95% UI. Hollow circles and whiskers: GBD 2023 estimates and 95% UI. Vertical lines: 2023 and 2030.

### Southeast

Age-specific TB incidence rates

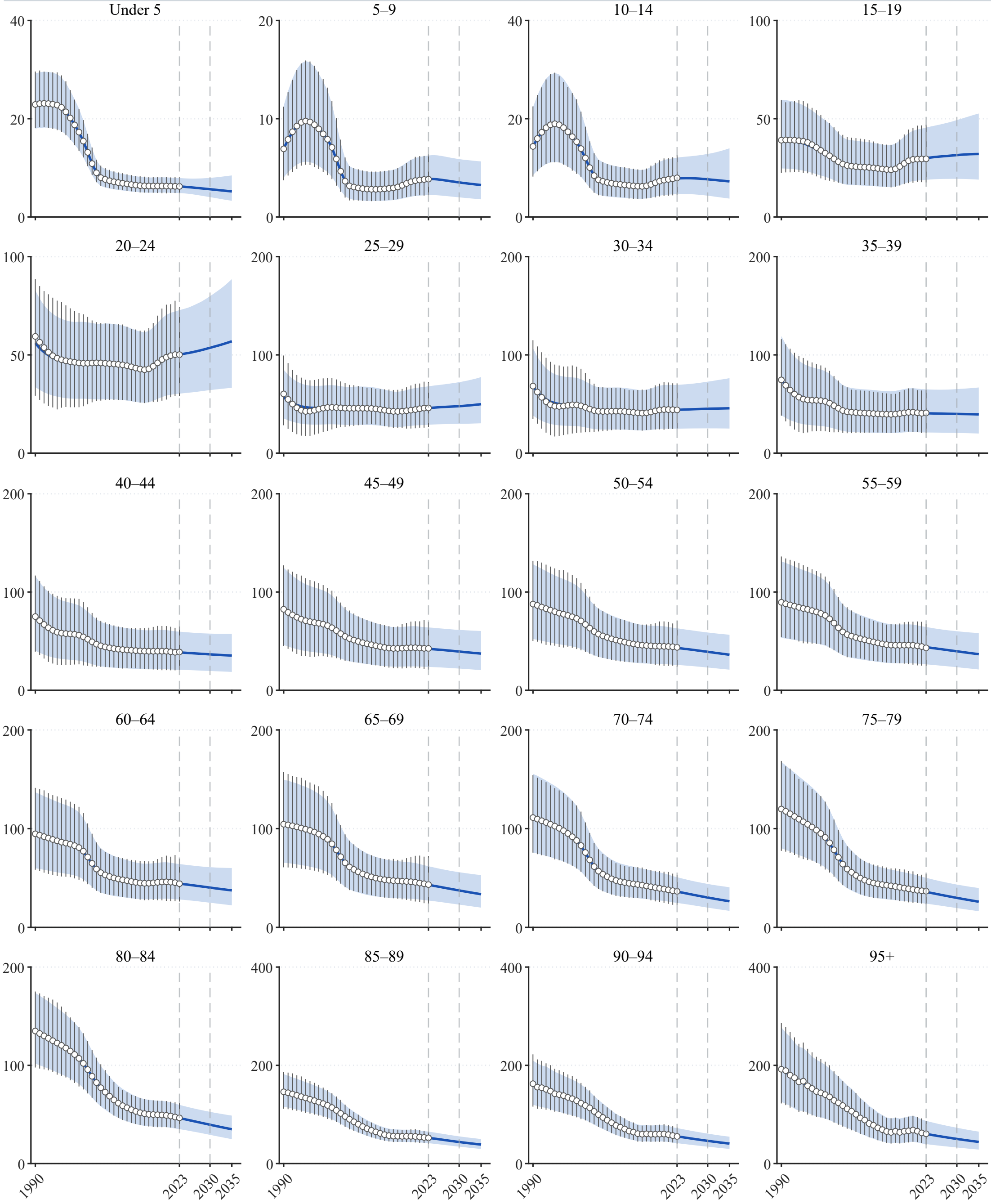


Incidence rates per 100,000 persons. Blue line: model median (fit 1990–2023, forecast 2024–2035). Pale blue band: model 95% UI. Hollow circles and whiskers: GBD 2023 estimates and 95% UI. Vertical lines: 2023 and 2030.

### Southeast

Aggregate TB incidence indicators

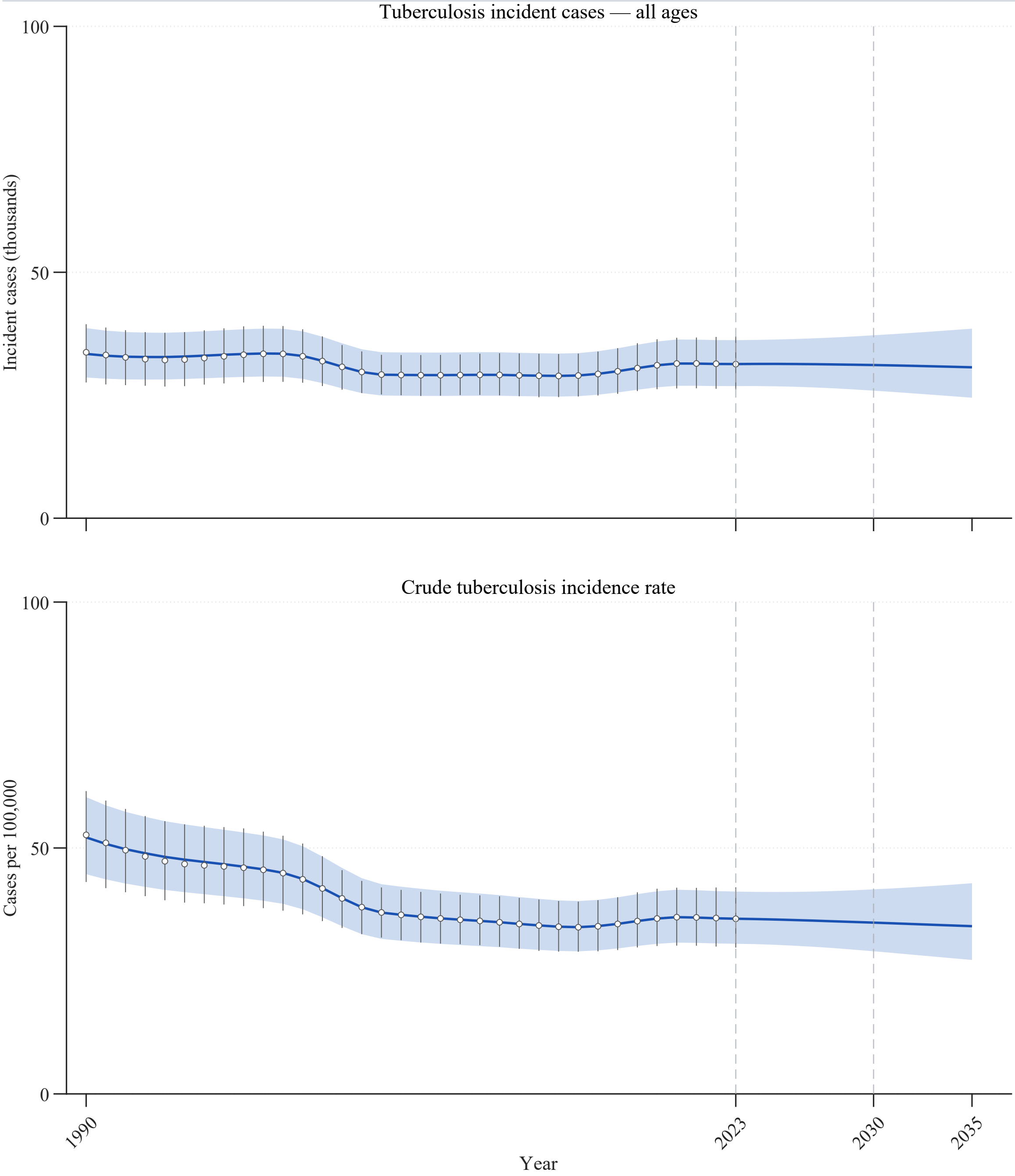



Incident cases (thousands) and crude rate per 100,000 persons. Blue line: model median (fit 1990–2023, forecast 2024–2035). Pale blue band: model 95% UI. Hollow circles and whiskers: GBD 2023 estimates and 95% UI. Vertical lines: 2023 and 2030.

### Espírito Santo

Age-specific TB incidence rates

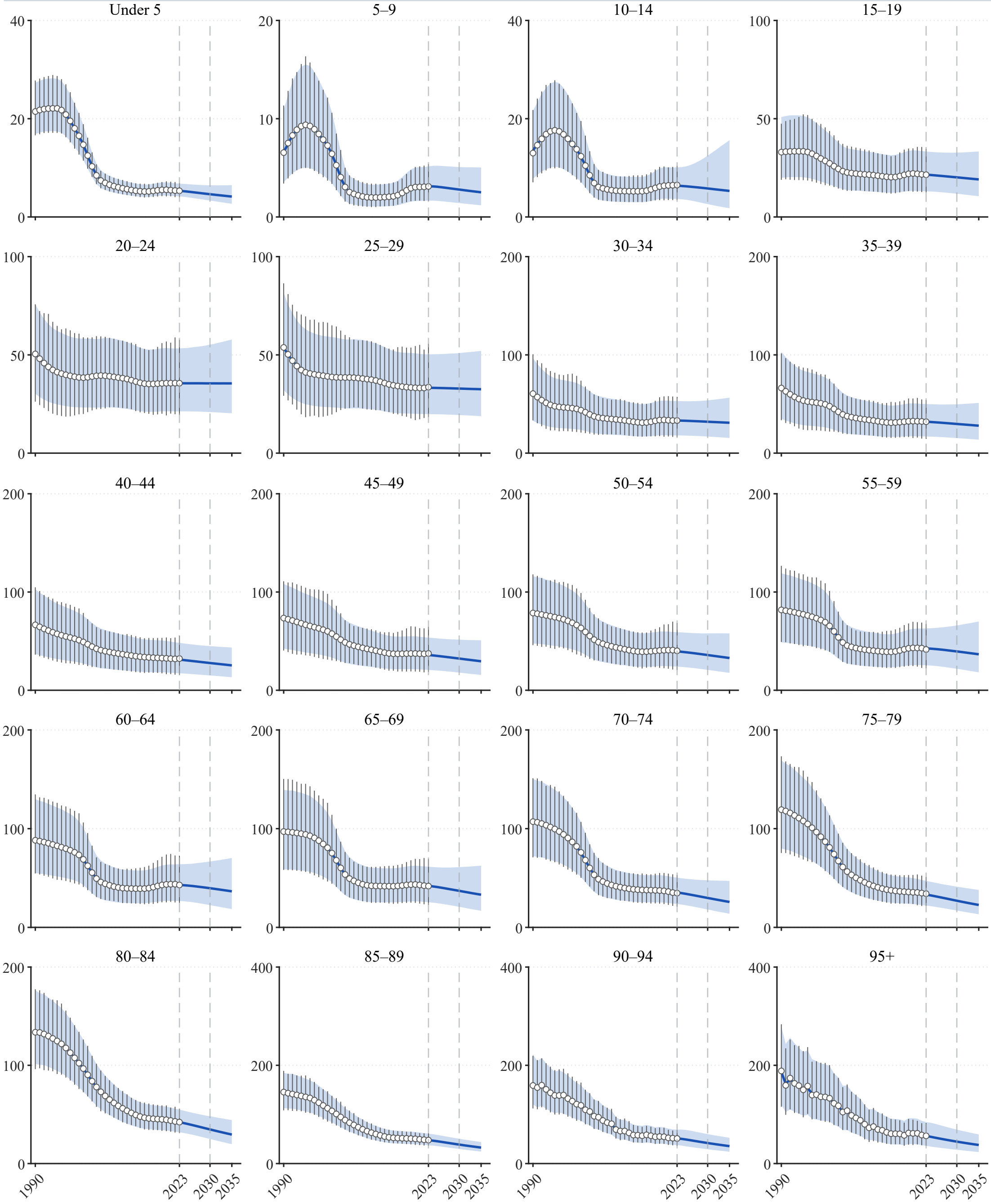


Incidence rates per 100,000 persons. Blue line: model median (fit 1990–2023, forecast 2024–2035). Pale blue band: model 95% UI. Hollow circles and whiskers: GBD 2023 estimates and 95% UI. Vertical lines: 2023 and 2030.

### Espírito Santo

Aggregate TB incidence indicators

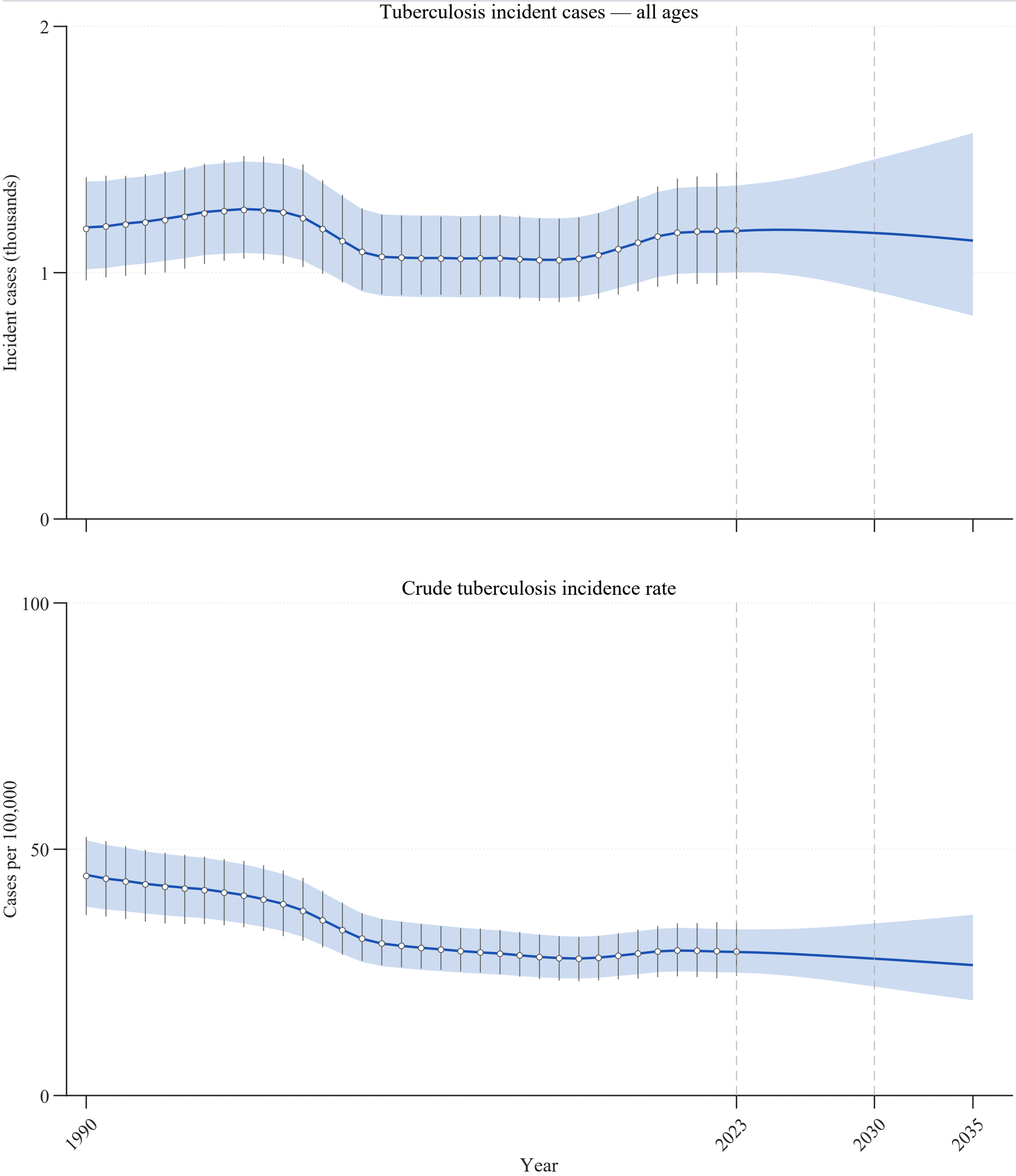



Incident cases (thousands) and crude rate per 100,000 persons. Blue line: model median (fit 1990–2023, forecast 2024–2035). Pale blue band: model 95% UI. Hollow circles and whiskers: GBD 2023 estimates and 95% UI. Vertical lines: 2023 and 2030.

### Minas Gerais

Age-specific TB incidence rates

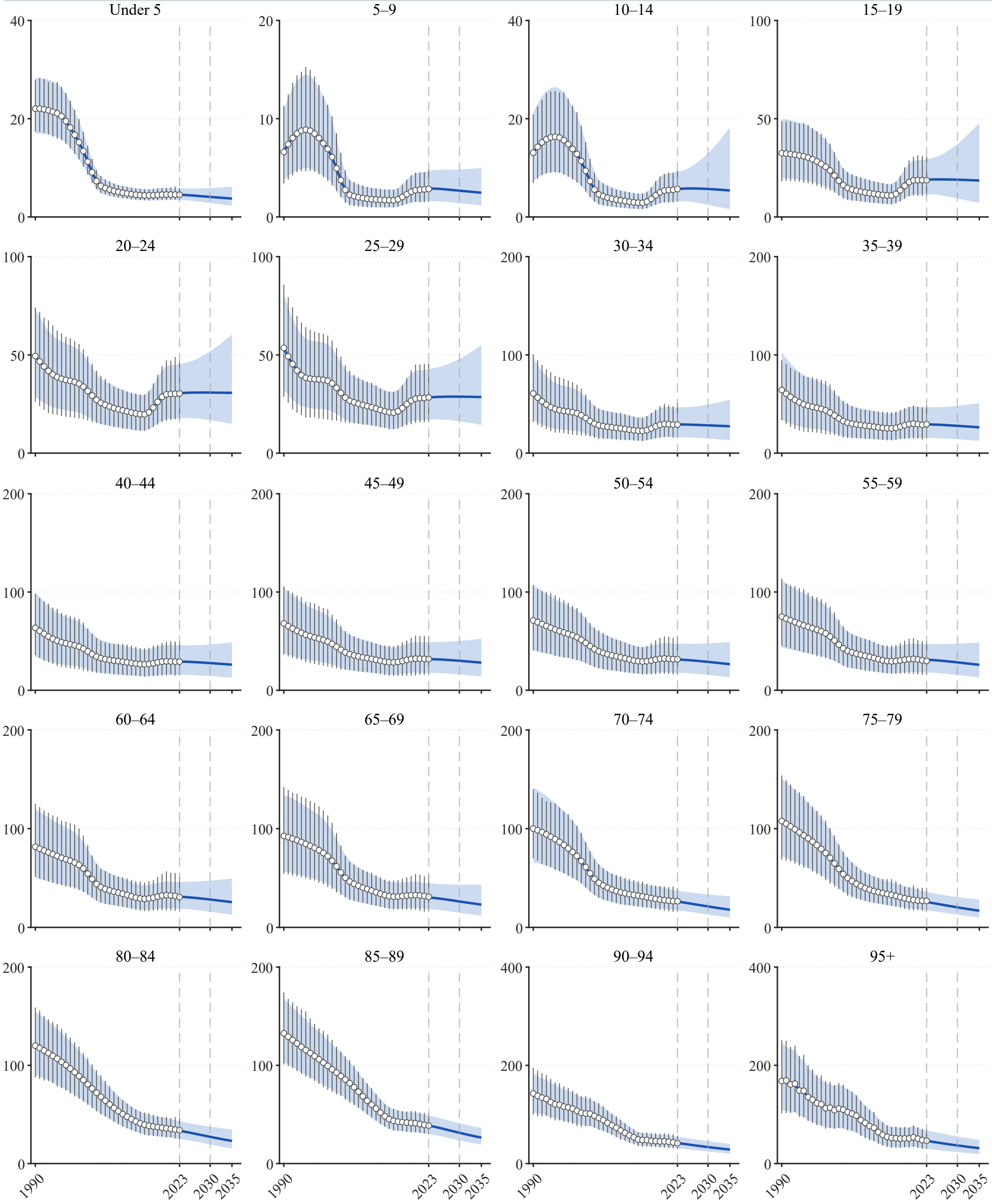


Incidence rates per 100,000 persons. Blue line: model median (fit 1990–2023, forecast 2024–2035). Pale blue band: model 95% UI. Hollow circles and whiskers: GBD 2023 estimates and 95% UI. Vertical lines: 2023 and 2030.

### Minas Gerais

Aggregate TB incidence indicators

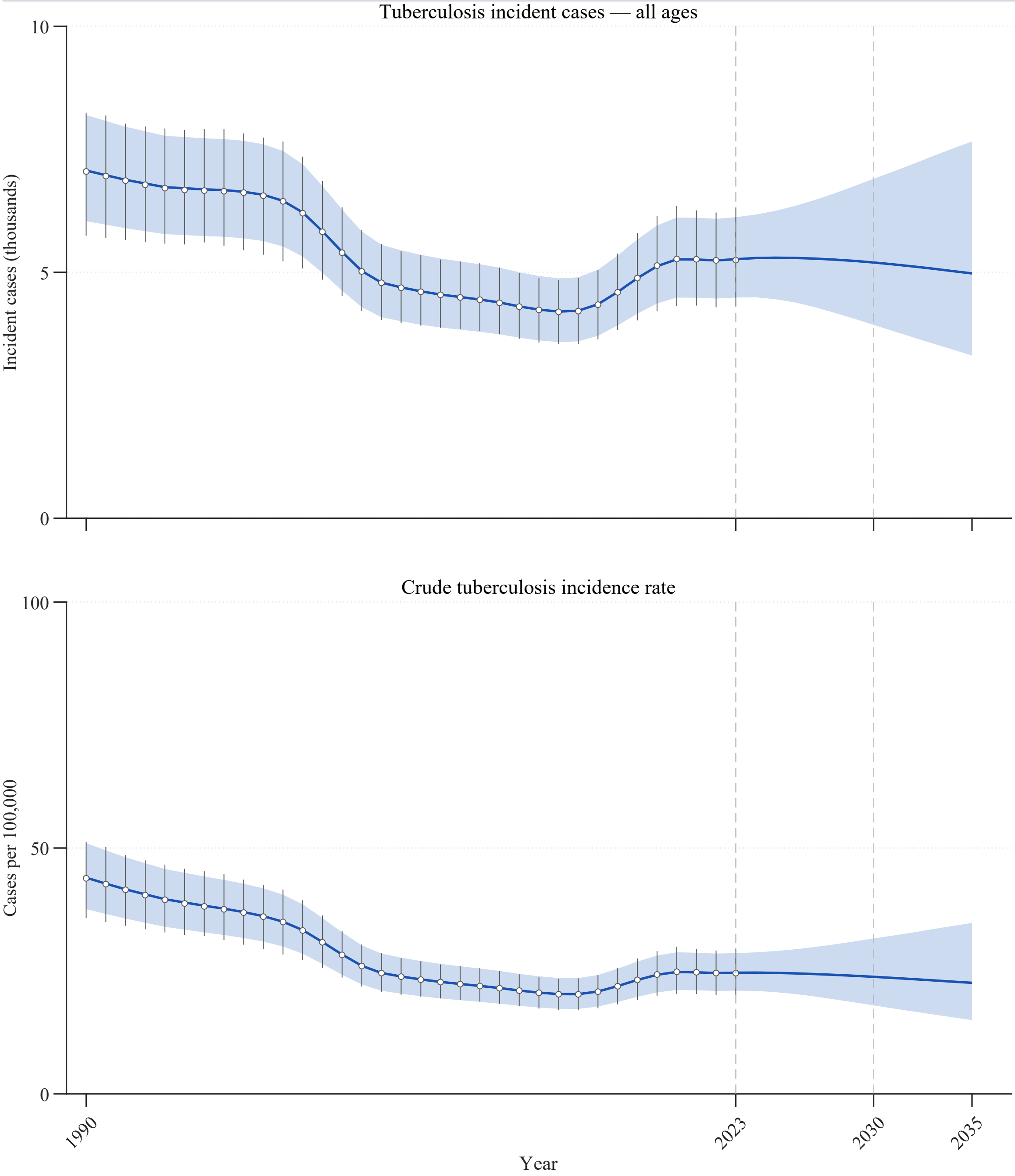


Incident cases (thousands) and crude rate per 100,000 persons. Blue line: model median (fit 1990–2023, forecast 2024–2035). Pale blue band: model 95% UI. Hollow circles and whiskers: GBD 2023 estimates and 95% UI. Vertical lines: 2023 and 2030.

### Rio de Janeiro

Age-specific TB incidence rates

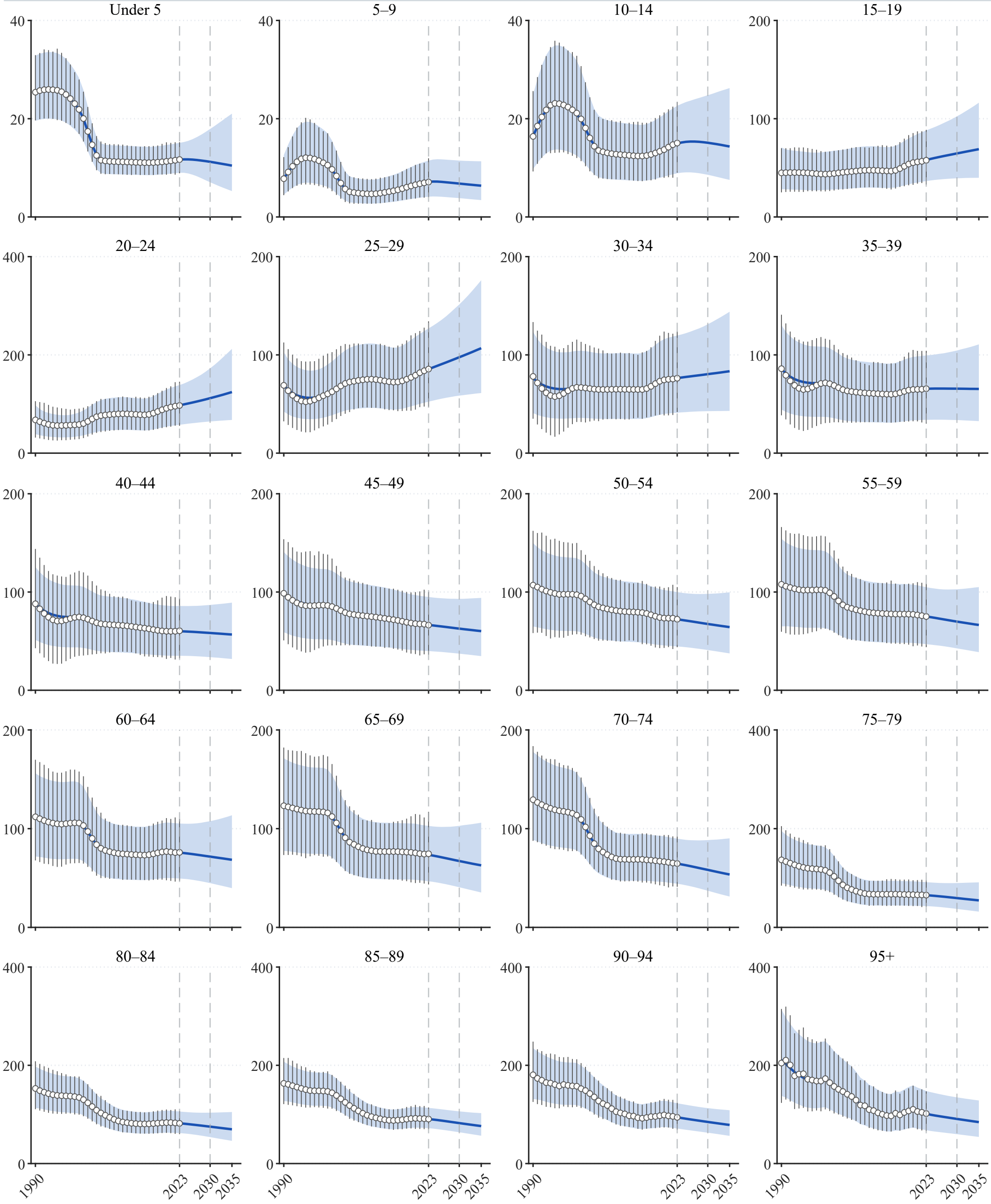


Incidence rates per 100,000 persons. Blue line: model median (fit 1990–2023, forecast 2024–2035). Pale blue band: model 95% UI. Hollow circles and whiskers: GBD 2023 estimates and 95% UI. Vertical lines: 2023 and 2030.

### Rio de Janeiro

Aggregate TB incidence indicators

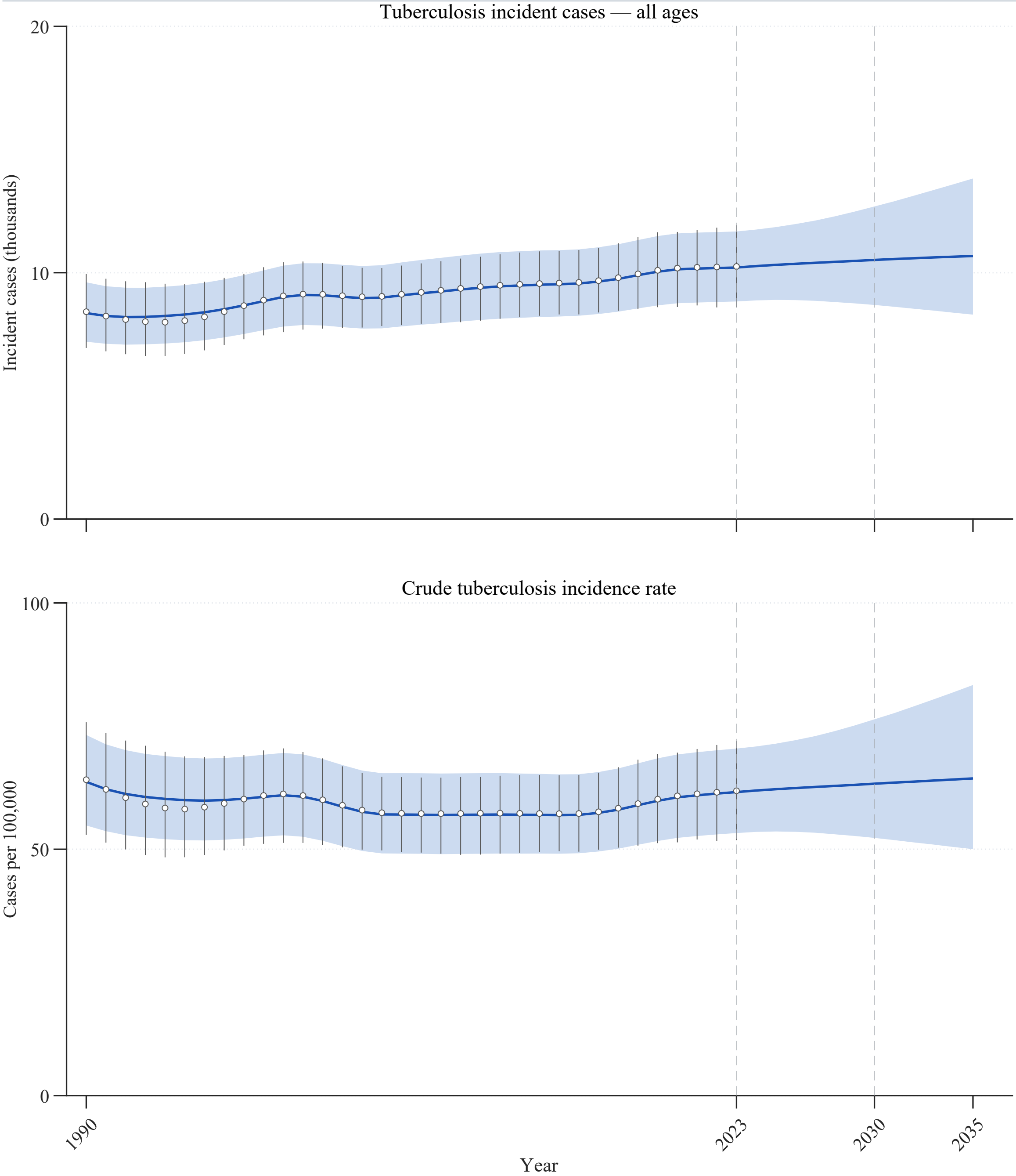


Incident cases (thousands) and crude rate per 100,000 persons. Blue line: model median (fit 1990–2023, forecast 2024–2035). Pale blue band: model 95% UI. Hollow circles and whiskers: GBD 2023 estimates and 95% UI. Vertical lines: 2023 and 2030.

### São Paulo

Age-specific TB incidence rates

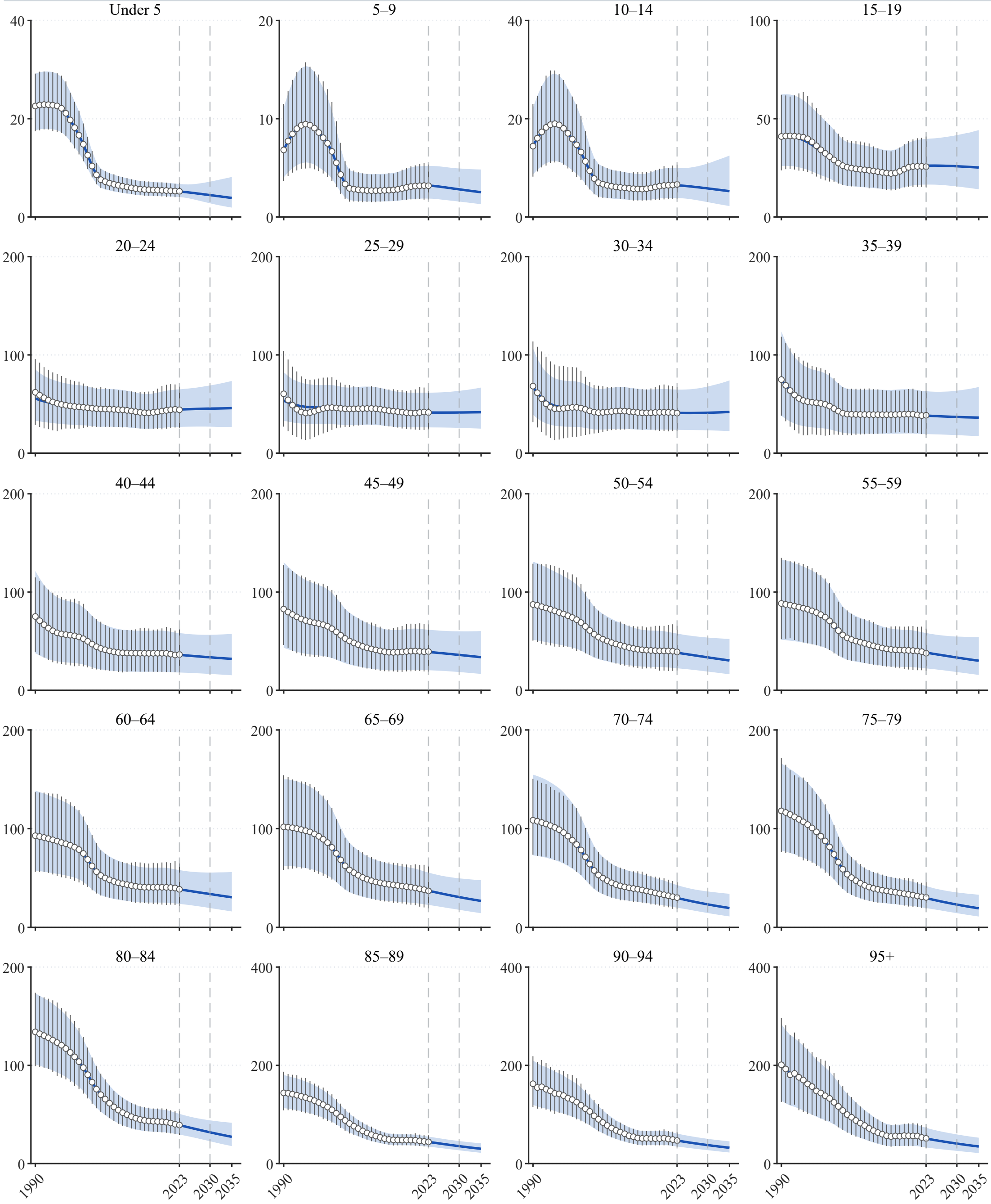


Incidence rates per 100,000 persons. Blue line: model median (fit 1990–2023, forecast 2024–2035). Pale blue band: model 95% UI. Hollow circles and whiskers: GBD 2023 estimates and 95% UI. Vertical lines: 2023 and 2030.

### São Paulo

Aggregate TB incidence indicators

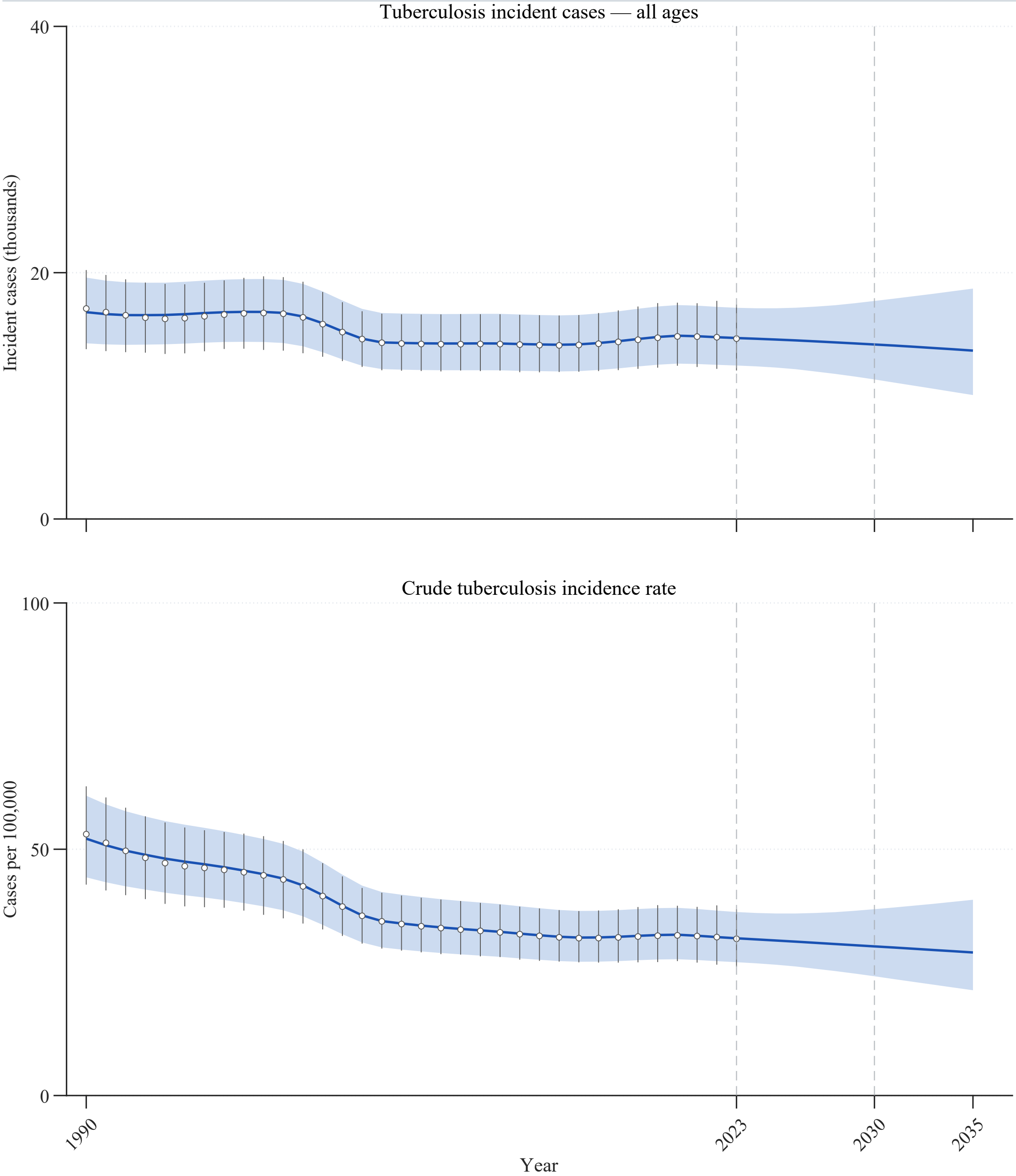


Incident cases (thousands) and crude rate per 100,000 persons. Blue line: model median (fit 1990–2023, forecast 2024–2035). Pale blue band: model 95% UI. Hollow circles and whiskers: GBD 2023 estimates and 95% UI. Vertical lines: 2023 and 2030.

### South

Age-specific TB incidence rates

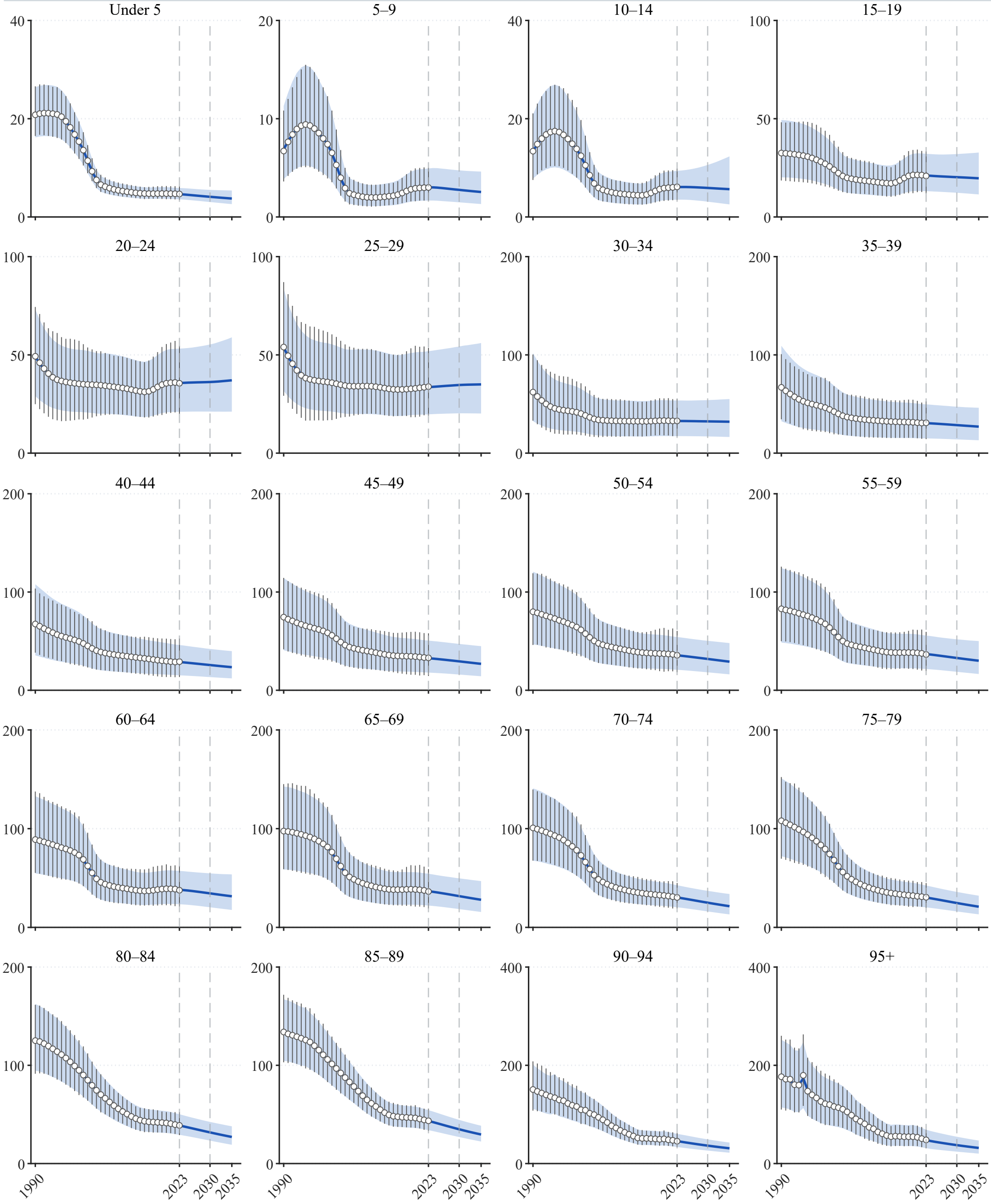


Incidence rates per 100,000 persons. Blue line: model median (fit 1990–2023, forecast 2024–2035). Pale blue band: model 95% UI. Hollow circles and whiskers: GBD 2023 estimates and 95% UI. Vertical lines: 2023 and 2030.

### South

Aggregate TB incidence indicators

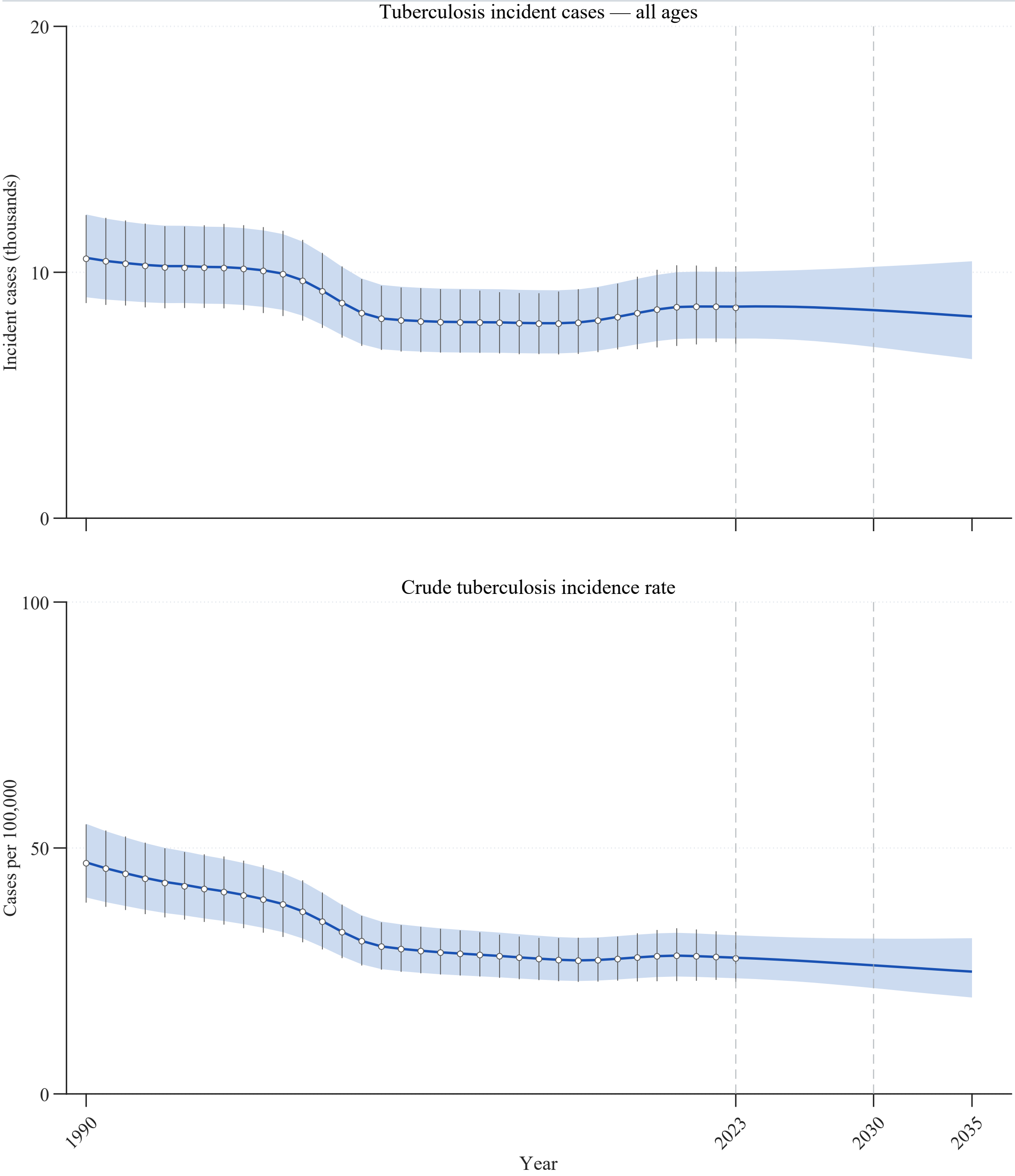



Incident cases (thousands) and crude rate per 100,000 persons. Blue line: model median (fit 1990–2023, forecast 2024–2035). Pale blue band: model 95% UI. Hollow circles and whiskers: GBD 2023 estimates and 95% UI. Vertical lines: 2023 and 2030.

### Paraná

Age-specific TB incidence rates

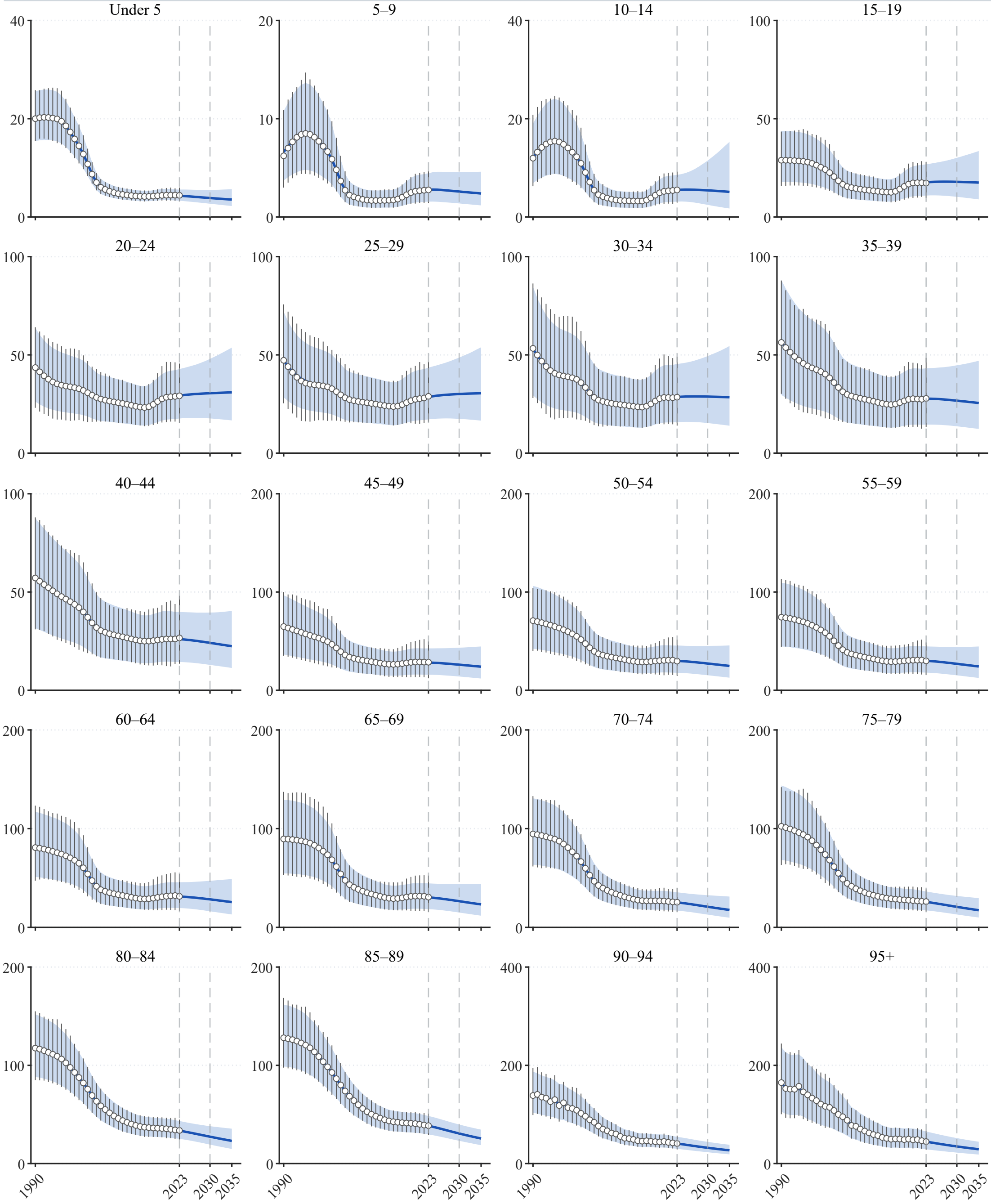


Incidence rates per 100,000 persons. Blue line: model median (fit 1990–2023, forecast 2024–2035). Pale blue band: model 95% UI. Hollow circles and whiskers: GBD 2023 estimates and 95% UI. Vertical lines: 2023 and 2030.

### Paraná

Aggregate TB incidence indicators

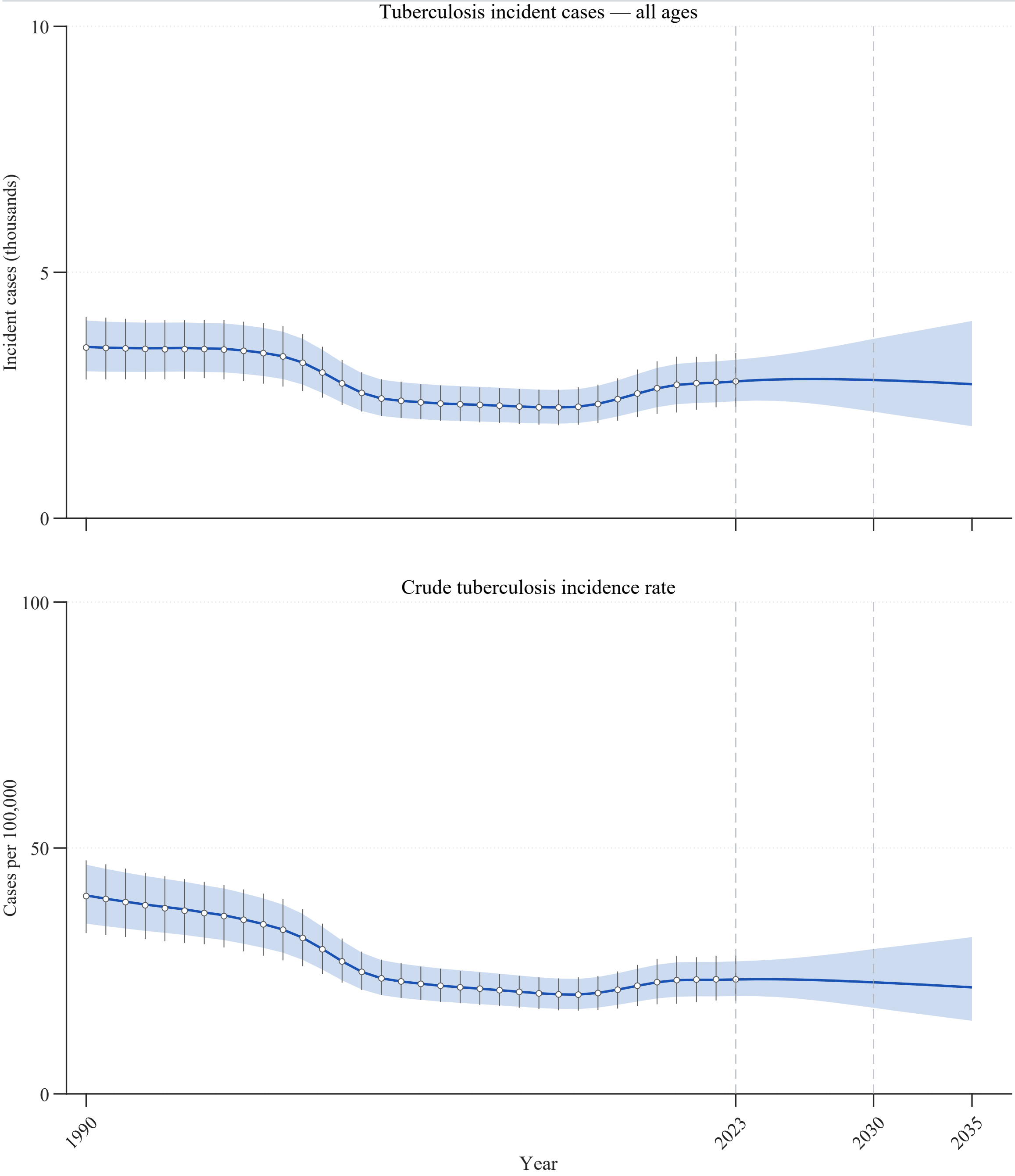



Incident cases (thousands) and crude rate per 100,000 persons. Blue line: model median (fit 1990–2023, forecast 2024–2035). Pale blue band: model 95% UI. Hollow circles and whiskers: GBD 2023 estimates and 95% UI. Vertical lines: 2023 and 2030.

### Rio Grande do Sul

Age-specific TB incidence rates

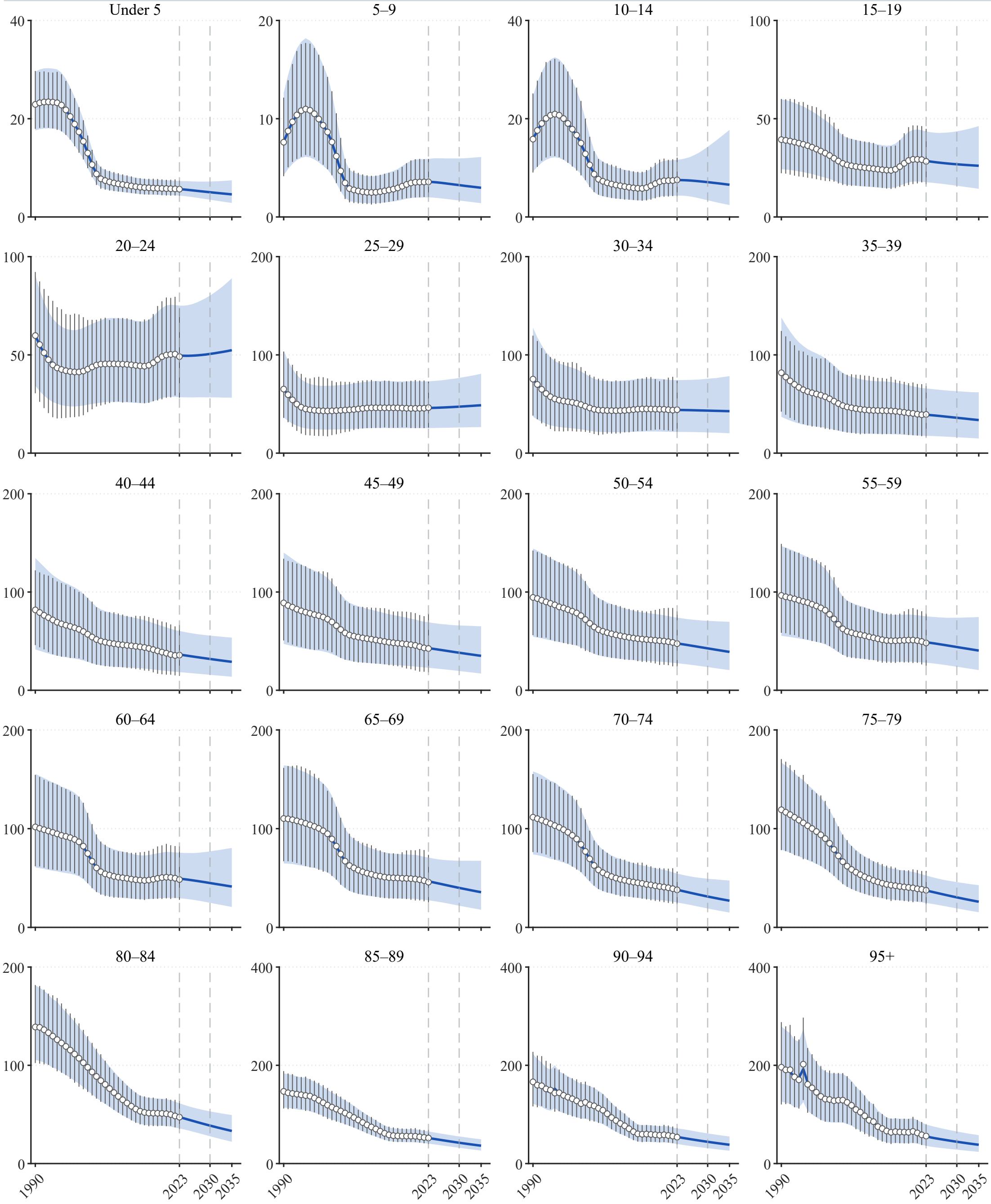


Incidence rates per 100,000 persons. Blue line: model median (fit 1990–2023, forecast 2024–2035). Pale blue band: model 95% UI. Hollow circles and whiskers: GBD 2023 estimates and 95% UI. Vertical lines: 2023 and 2030.

### Rio Grande do Sul

Aggregate TB incidence indicators

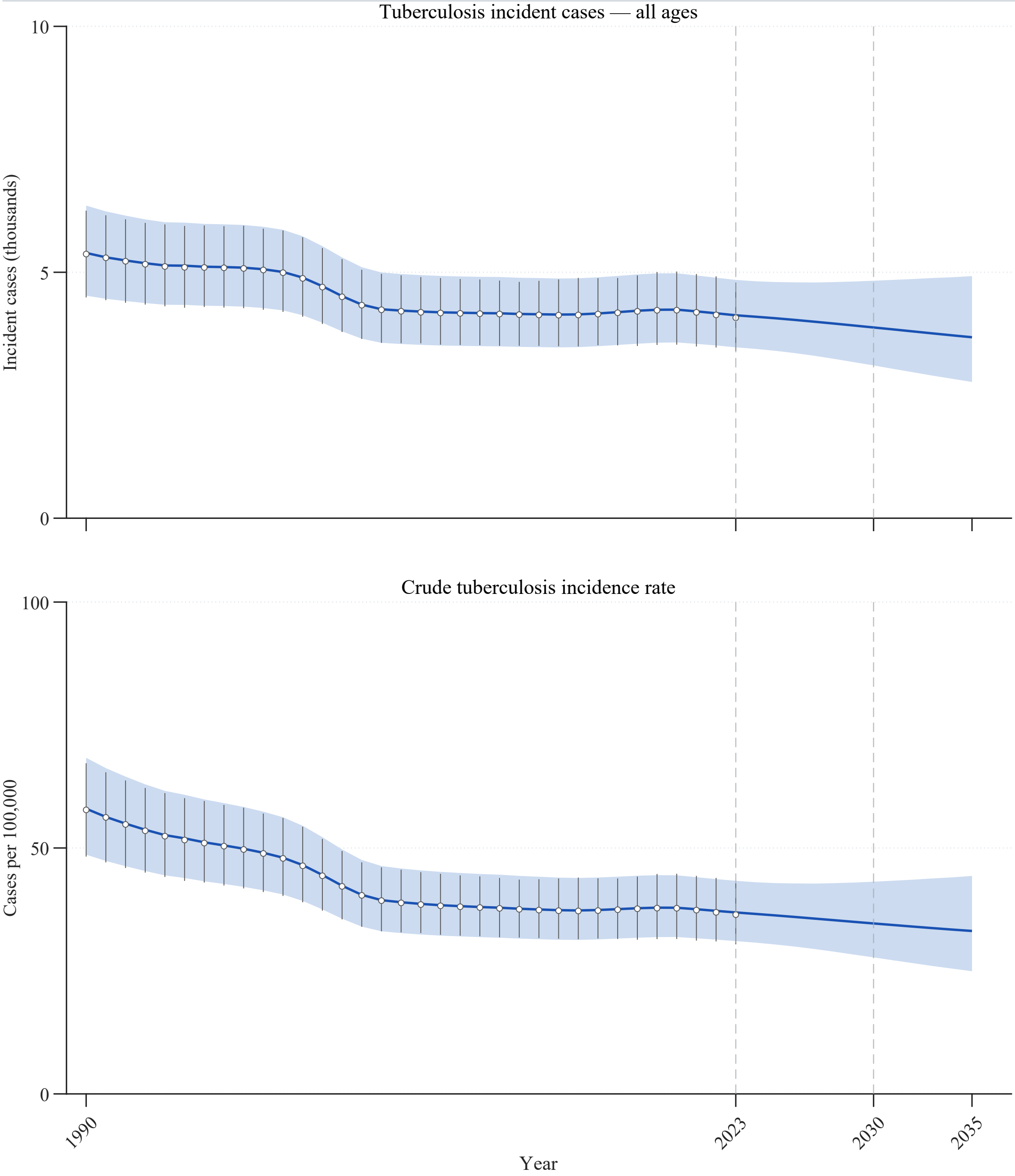



Incident cases (thousands) and crude rate per 100,000 persons. Blue line: model median (fit 1990–2023, forecast 2024–2035). Pale blue band: model 95% UI. Hollow circles and whiskers: GBD 2023 estimates and 95% UI. Vertical lines: 2023 and 2030.

### Santa Catarina

Age-specific TB incidence rates

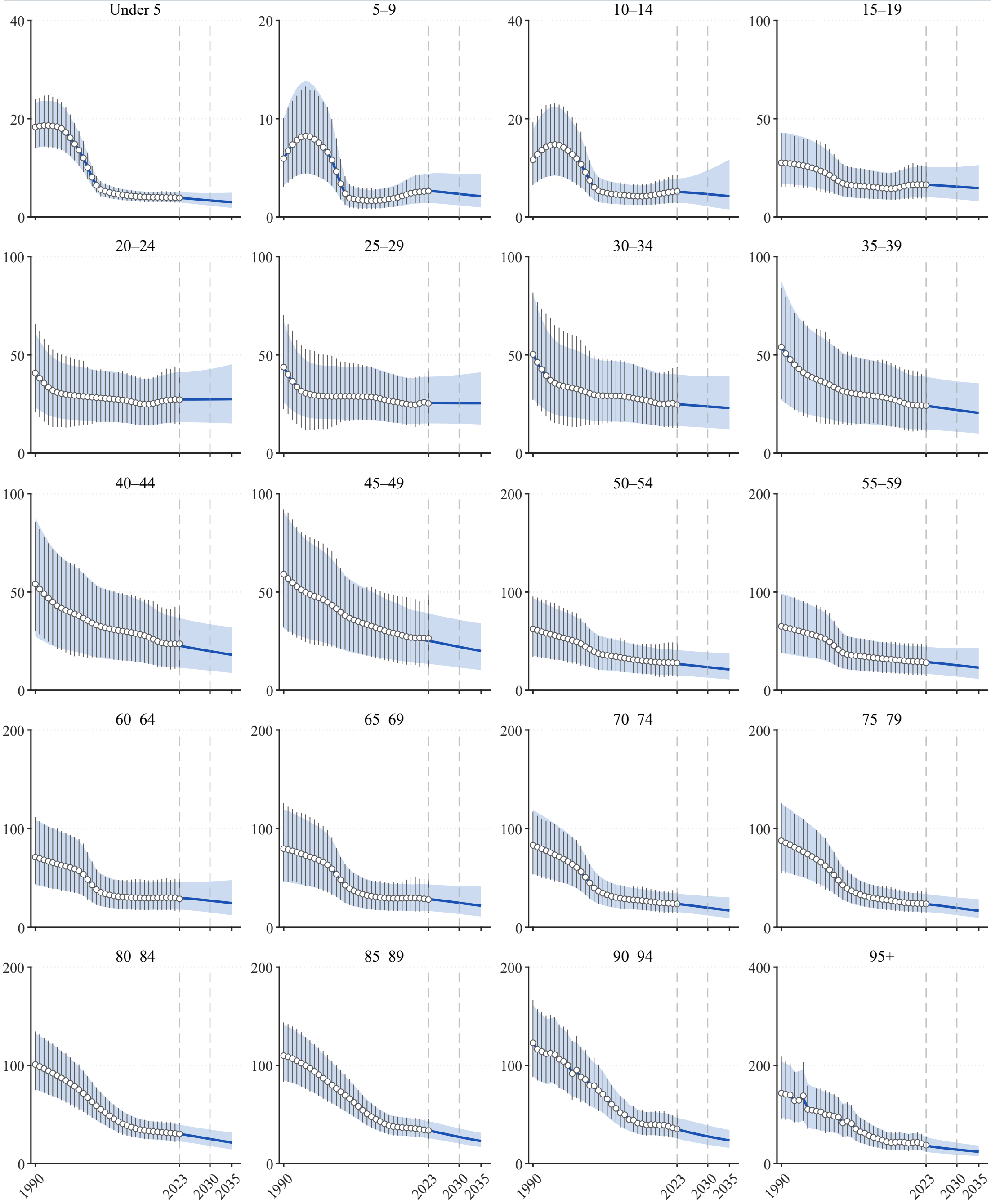


Incidence rates per 100,000 persons. Blue line: model median (fit 1990–2023, forecast 2024–2035). Pale blue band: model 95% UI. Hollow circles and whiskers: GBD 2023 estimates and 95% UI. Vertical lines: 2023 and 2030.

### Santa Catarina

Aggregate TB incidence indicators

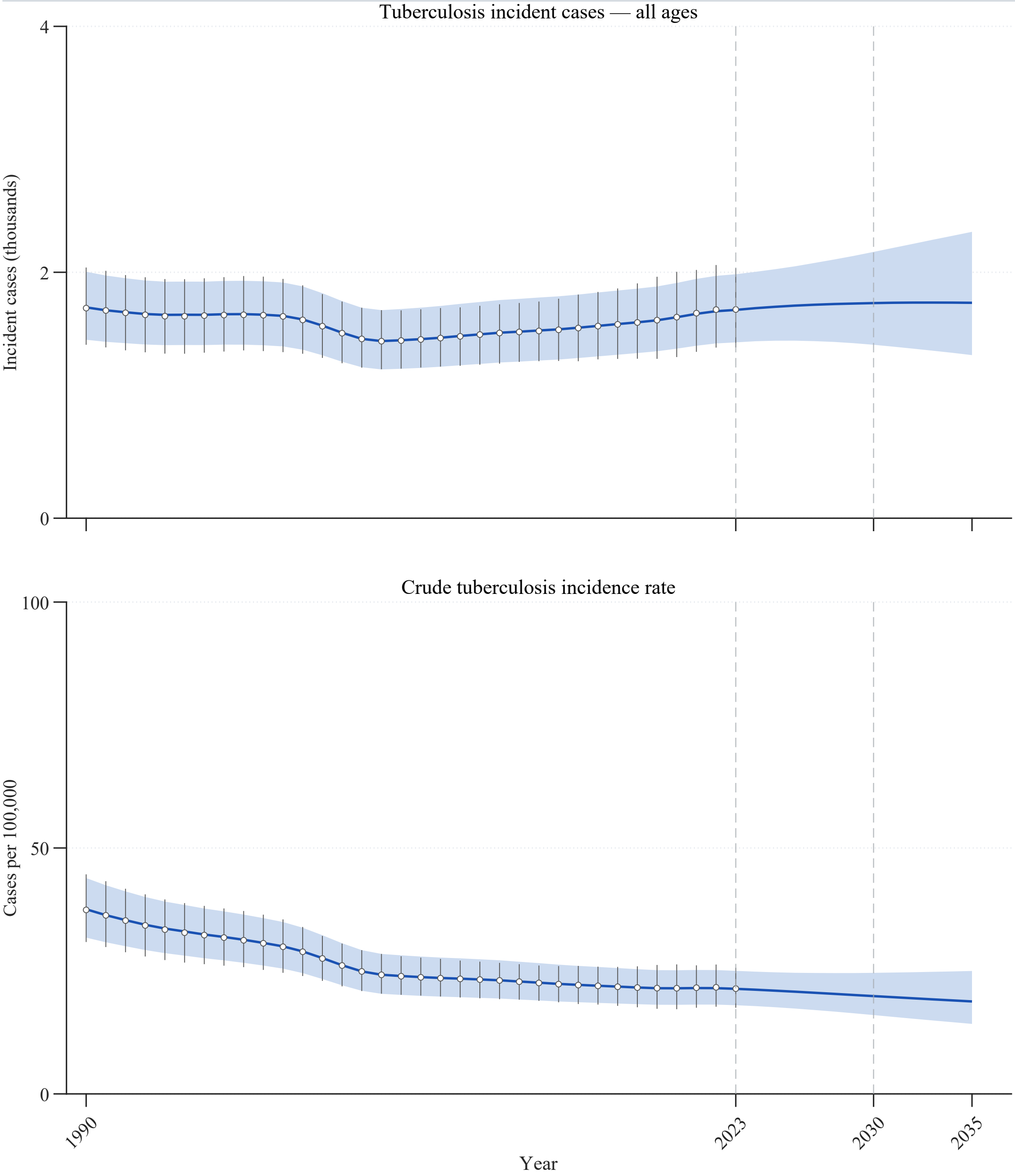


Incident cases (thousands) and crude rate per 100,000 persons. Blue line: model median (fit 1990–2023, forecast 2024–2035). Pale blue band: model 95% UI. Hollow circles and whiskers: GBD 2023 estimates and 95% UI. Vertical lines: 2023 and 2030.
