## Supplementary_File_S4_Epidemiological_Tables for "Population aging and progress toward the End TB Strategy targets in Brazil, 1990–2035"

Epidemiological tables: tuberculosis burden, demographic decomposition, and progress towards the End TB Strategy targets, 2015–2035

---

Results for Brazil, five macroregions, and 27 federative units, based on GBD 2023 and the Bayesian model described in Supplementary File S1. Historical levels are modeled; years from 2024 onward are forecasts. The GBD cause excludes HIV-associated tuberculosis; comparisons with all-form End TB targets are partial.

Values are posterior medians with 95% uncertainty intervals (UI; 2.5th and 97.5th percentiles), except probabilities. Additional decimals are shown for the entire cell where one decimal would display a nonzero value as 0.0; death counts are rounded to whole numbers. Paired changes and contributions are summarized within trajectories; medians need not add or equal differences between displayed medians. Brazil and macroregions are derived from joint trajectories, not sums of state medians.

---

#### Contents



| Table | Outcome / analysis | Brazil, North, Northeast | Continuation: Southeast, South, Central-West |
| --- | --- | ---: | ---: |
| **S4.1** | Crude TB incidence rate – levels and changes | 2 | 3 |
| **S4.1** | TB deaths – levels and changes | 4 | 5 |
| **S4.2** | Incidence decomposition – 2015–2030 – relative | 6 | 7 |
| **S4.2** | Incidence decomposition – 2015–2030 – absolute | 8 | 9 |
| **S4.2** | Incidence decomposition – 2026–2030 – relative | 10 | 11 |
| **S4.2** | Incidence decomposition – 2026–2030 – absolute | 12 | 13 |
| **S4.2** | Incidence decomposition – 2026–2035 – relative | 14 | 15 |
| **S4.2** | Incidence decomposition – 2026–2035 – absolute | 16 | 17 |
| **S4.3** | Death decomposition – 2015–2030 – relative | 18 | 19 |
| **S4.3** | Death decomposition – 2015–2030 – absolute | 20 | 21 |
| **S4.3** | Death decomposition – 2026–2030 – relative | 22 | 23 |
| **S4.3** | Death decomposition – 2026–2030 – absolute | 24 | 25 |
| **S4.3** | Death decomposition – 2026–2035 – relative | 26 | 27 |
| **S4.3** | Death decomposition – 2026–2035 – absolute | 28 | 29 |
| **S4.4** | Crude TB incidence rate | 30 | 31 |
| **S4.4** | TB deaths | 32 | 33 |

### Supplementary Table S4.1

Crude TB incidence rate: modeled levels, forecasts, paired changes, and probabilities.

| | Modeled levels and forecasts | | | | Relative change (+ = increase) | | Probability of decrease | |
|---|---|---|---|---|---|---|---|---|
| **Geographical area** | 2015<br>per 100,000 (95% UI) | 2023<br>per 100,000 (95% UI) | 2030<br>per 100,000 (95% UI) | 2035<br>per 100,000 (95% UI) | 2030 vs 2015<br>Change, % (95% UI) | 2035 vs 2015<br>Change, % (95% UI) | 2030<br>Pr(decrease) | 2035<br>Pr(decrease) |
| **Brazil** | **32.3**<br>(27.7 to 37.2) | **34.9**<br>(30.0 to 40.3) | **33.8**<br>(28.6 to 39.7) | **33.0**<br>(27.2 to 40.0) | **4.9**<br>(−2.7 to 13.2) | **2.4**<br>(−9.5 to 16.4) | **10.7%** | **35.5%** |
| **North** | **40.9**<br>(35.1 to 47.2) | **50.2**<br>(42.9 to 58.1) | **51.7**<br>(42.7 to 62.2) | **52.9**<br>(41.8 to 67.0) | **26.3**<br>(13.2 to 41.5) | **29.1**<br>(8.2 to 55.7) | **<0.1%** | **0.2%** |
| Acre | **46.1**<br>(39.6 to 53.1) | **57.6**<br>(49.3 to 66.7) | **57.3**<br>(45.8 to 71.8) | **56.9**<br>(41.9 to 79.0) | **24.5**<br>(5.4 to 48.1) | **23.5**<br>(−5.6 to 65.6) | **0.5%** | **6.3%** |
| Amapá | **36.3**<br>(30.8 to 42.3) | **50.8**<br>(42.7 to 59.5) | **51.5**<br>(39.2 to 68.6) | **52.4**<br>(35.6 to 81.6) | **42.0**<br>(14.0 to 80.4) | **44.4**<br>(1.6 to 118.4) | **0.1%** | **2.0%** |
| Amazonas | **65.6**<br>(56.6 to 75.2) | **86.5**<br>(74.0 to 100.0) | **95.2**<br>(75.3 to 120.4) | **101.3**<br>(73.8 to 140.5) | **45.3**<br>(21.5 to 74.6) | **54.8**<br>(17.0 to 107.3) | **<0.1%** | **0.1%** |
| Pará | **37.8**<br>(32.3 to 43.8) | **41.5**<br>(35.3 to 48.3) | **40.1**<br>(32.3 to 49.7) | **39.1**<br>(29.2 to 52.5) | **6.2**<br>(−8.6 to 23.7) | **3.3**<br>(−19.1 to 33.3) | **21.4%** | **39.3%** |
| Rondônia | **24.5**<br>(20.9 to 28.4) | **31.3**<br>(26.6 to 36.4) | **30.8**<br>(23.6 to 40.4) | **30.1**<br>(20.3 to 45.3) | **26.1**<br>(1.3 to 57.7) | **22.9**<br>(−14.5 to 80.0) | **1.9%** | **13.3%** |
| Roraima | **32.8**<br>(27.6 to 38.5) | **41.4**<br>(34.6 to 49.0) | **39.5**<br>(29.9 to 52.1) | **38.9**<br>(26.0 to 58.7) | **20.6**<br>(−3.0 to 50.3) | **18.7**<br>(−17.4 to 73.1) | **4.5%** | **17.4%** |
| Tocantins | **16.4**<br>(14.0 to 19.0) | **22.7**<br>(19.2 to 26.5) | **21.7**<br>(15.7 to 30.3) | **20.8**<br>(12.6 to 35.5) | **32.2**<br>(−0.6 to 77.5) | **27.0**<br>(−21.5 to 111.8) | **2.8%** | **16.2%** |
| **Northeast** | **32.5**<br>(28.1 to 37.2) | **35.5**<br>(30.6 to 40.7) | **33.3**<br>(28.1 to 39.3) | **31.8**<br>(25.9 to 39.1) | **2.5**<br>(−6.3 to 12.2) | **−2.1**<br>(−15.5 to 14.1) | **29.5%** | **61.1%** |
| Alagoas | **28.3**<br>(24.5 to 32.5) | **30.5**<br>(26.2 to 35.0) | **28.4**<br>(23.0 to 35.2) | **26.8**<br>(19.9 to 36.5) | **0.4**<br>(−14.3 to 18.0) | **−5.2**<br>(−27.1 to 24.6) | **47.9%** | **65.8%** |
| Bahia | **31.4**<br>(27.2 to 36.0) | **35.6**<br>(30.7 to 40.8) | **33.4**<br>(26.6 to 42.0) | **31.6**<br>(22.8 to 44.2) | **6.2**<br>(−11.1 to 27.6) | **0.5**<br>(−24.9 to 36.9) | **25.1%** | **48.5%** |
| Ceará | **36.3**<br>(31.3 to 41.7) | **36.3**<br>(31.1 to 41.8) | **32.9**<br>(27.0 to 39.8) | **30.9**<br>(23.8 to 40.0) | **−9.5**<br>(−20.5 to 3.0) | **−15.0**<br>(−31.5 to 5.8) | **93.7%** | **93.2%** |
| Maranhão | **30.2**<br>(25.9 to 34.7) | **37.0**<br>(31.5 to 42.9) | **36.0**<br>(27.5 to 47.2) | **34.9**<br>(23.4 to 53.2) | **19.3**<br>(−4.6 to 49.5) | **15.9**<br>(−20.3 to 71.0) | **5.8%** | **21.7%** |
| Paraíba | **27.0**<br>(23.1 to 31.2) | **28.9**<br>(24.7 to 33.5) | **27.5**<br>(21.7 to 35.0) | **26.3**<br>(18.8 to 37.3) | **2.1**<br>(−15.1 to 23.3) | **−2.4**<br>(−27.9 to 33.8) | **41.3%** | **56.2%** |
| Pernambuco | **40.3**<br>(34.6 to 46.3) | **41.1**<br>(35.3 to 47.3) | **37.9**<br>(31.1 to 45.9) | **35.9**<br>(27.7 to 46.5) | **−5.9**<br>(−17.3 to 7.1) | **−11.0**<br>(−28.0 to 10.6) | **82.7%** | **85.8%** |
| Piauí | **28.1**<br>(24.2 to 32.2) | **34.9**<br>(29.8 to 40.3) | **33.0**<br>(24.9 to 44.1) | **31.4**<br>(20.6 to 49.2) | **17.8**<br>(−7.4 to 50.8) | **12.0**<br>(−24.4 to 71.0) | **8.8%** | **28.5%** |
| Rio Grande do Norte | **29.7**<br>(25.5 to 34.2) | **32.1**<br>(27.5 to 37.1) | **30.0**<br>(24.1 to 37.2) | **28.5**<br>(21.2 to 38.4) | **1.3**<br>(−13.7 to 19.1) | **−4.0**<br>(−25.6 to 25.4) | **43.7%** | **62.3%** |
| Sergipe | **26.1**<br>(22.4 to 30.1) | **28.9**<br>(24.8 to 33.4) | **27.5**<br>(22.0 to 34.4) | **26.3**<br>(19.4 to 35.9) | **5.6**<br>(−10.5 to 25.2) | **1.0**<br>(−22.7 to 33.2) | **25.9%** | **47.2%** |

### **Supplementary Table S4.1** (continued)

Crude TB incidence rate: modeled levels, forecasts, paired changes, and probabilities.

| | Modeled levels and forecasts | | | | Relative change (+ = increase) | | Probability of decrease | |
|---|---|---|---|---|---|---|---|---|
| **Geographical area** | 2015<br>per 100,000 (95% UI) | 2023<br>per 100,000 (95% UI) | 2030<br>per 100,000 (95% UI) | 2035<br>per 100,000 (95% UI) | 2030 vs 2015<br>Change, % (95% UI) | 2035 vs 2015<br>Change, % (95% UI) | 2030<br>Pr(decrease) | 2035<br>Pr(decrease) |
| **Southeast** | **33.9**<br>(29.0 to 39.2) | **35.6**<br>(30.5 to 41.1) | **34.8**<br>(29.0 to 41.6) | **34.1**<br>(27.2 to 42.8) | **2.7**<br>(−7.3 to 14.2) | **0.6**<br>(−15.0 to 20.4) | **30.5%** | **47.1%** |
| Espírito Santo | **27.8**<br>(23.7 to 32.2) | **29.1**<br>(25.0 to 33.7) | **27.8**<br>(22.1 to 34.9) | **26.5**<br>(19.3 to 36.7) | **−0.1**<br>(−16.0 to 19.9) | **−4.6**<br>(−27.9 to 28.2) | **50.3%** | **63.1%** |
| Minas Gerais | **20.3**<br>(17.3 to 23.5) | **24.6**<br>(21.0 to 28.6) | **23.8**<br>(18.0 to 31.6) | **22.6**<br>(15.0 to 34.8) | **17.4**<br>(−6.8 to 49.3) | **11.6**<br>(−23.7 to 66.8) | **8.4%** | **28.6%** |
| Rio de Janeiro | **57.0**<br>(49.2 to 65.2) | **61.6**<br>(53.3 to 70.4) | **63.3**<br>(52.3 to 76.4) | **64.4**<br>(50.0 to 83.3) | **11.2**<br>(−2.0 to 26.7) | **13.1**<br>(−8.3 to 40.8) | **4.9%** | **12.0%** |
| São Paulo | **32.1**<br>(27.2 to 37.5) | **31.9**<br>(27.1 to 37.3) | **30.3**<br>(24.2 to 37.8) | **29.0**<br>(21.4 to 39.7) | **−5.6**<br>(−19.3 to 11.2) | **−9.4**<br>(−30.3 to 19.4) | **76.2%** | **76.8%** |
| **South** | **27.1**<br>(23.0 to 31.7) | **27.7**<br>(23.5 to 32.2) | **26.1**<br>(21.5 to 31.6) | **24.9**<br>(19.6 to 31.7) | **−3.7**<br>(−14.0 to 8.2) | **−8.4**<br>(−23.4 to 10.9) | **74.0%** | **82.1%** |
| Paraná | **20.2**<br>(17.2 to 23.4) | **23.3**<br>(19.9 to 26.9) | **22.7**<br>(17.5 to 29.4) | **21.7**<br>(14.9 to 31.9) | **12.4**<br>(−8.9 to 39.6) | **7.4**<br>(−24.0 to 53.7) | **13.4%** | **34.3%** |
| Rio Grande do Sul | **37.3**<br>(31.3 to 43.9) | **36.9**<br>(31.1 to 43.3) | **34.7**<br>(27.8 to 43.1) | **33.1**<br>(24.9 to 44.3) | **−7.1**<br>(−19.7 to 8.4) | **−11.2**<br>(−29.6 to 13.7) | **83.2%** | **83.4%** |
| Santa Catarina | **22.2**<br>(18.6 to 26.0) | **21.4**<br>(18.0 to 25.0) | **19.9**<br>(16.0 to 24.6) | **18.8**<br>(14.2 to 25.0) | **−10.3**<br>(−22.0 to 4.1) | **−15.2**<br>(−32.3 to 8.1) | **92.8%** | **91.4%** |
| **Central-West** | **22.3**<br>(19.0 to 25.8) | **26.6**<br>(22.6 to 30.9) | **25.3**<br>(20.6 to 31.0) | **24.4**<br>(18.7 to 32.2) | **13.6**<br>(−0.4 to 30.8) | **9.3**<br>(−11.6 to 38.9) | **2.9%** | **20.9%** |
| Federal District | **15.5**<br>(13.1 to 18.1) | **20.4**<br>(17.2 to 24.0) | **19.1**<br>(14.1 to 26.2) | **17.7**<br>(11.5 to 28.5) | **23.1**<br>(−4.4 to 62.0) | **14.1**<br>(−23.1 to 79.1) | **5.4%** | **26.0%** |
| Goiás | **14.5**<br>(12.3 to 16.9) | **20.0**<br>(16.9 to 23.4) | **19.1**<br>(13.8 to 26.5) | **18.2**<br>(11.2 to 30.4) | **31.7**<br>(−0.5 to 76.7) | **25.7**<br>(−20.5 to 105.5) | **2.7%** | **16.4%** |
| Mato Grosso | **36.7**<br>(31.4 to 42.6) | **39.2**<br>(33.4 to 45.7) | **36.9**<br>(29.5 to 46.2) | **35.4**<br>(26.2 to 48.4) | **0.3**<br>(−14.7 to 18.6) | **−3.7**<br>(−25.6 to 26.8) | **48.3%** | **61.3%** |
| Mato Grosso do Sul | **30.3**<br>(26.0 to 34.9) | **33.0**<br>(28.2 to 38.2) | **30.9**<br>(24.8 to 38.6) | **29.6**<br>(22.0 to 40.5) | **2.2**<br>(−12.9 to 20.8) | **−2.0**<br>(−24.6 to 28.8) | **39.3%** | **56.1%** |

**Notes.** Changes are paired relative to 2015; positive values indicate increases. Probabilities are posterior probabilities of a lower burden than in 2015 (0.0% or 100.0% indicates none or all of 100,000 trajectories); $< 0.1\%$ and $> 99.9\%$ denote nonzero probabilities below 0.1% and probabilities above 99.9% but below 100%, respectively. No trajectory reached the applicable End TB target in any territory in either horizon for either outcome (estimated probability $< 0.1\%$). The 2030/2035 targets are 80/90% lower incidence rates and 90/95% fewer deaths, respectively. Comparisons exclude HIV-associated TB. UI = 95% uncertainty interval.

### Supplementary Table S4.1

TB deaths: modeled levels, forecasts, paired changes, and probabilities.

| | Modeled levels and forecasts | | | | Relative change (+ = increase) | | Probability of decrease | |
|---|---|---|---|---|---|---|---|---|
| **Geographical area** | 2015<br>number (95% UI) | 2023<br>number (95% UI) | 2030<br>number (95% UI) | 2035<br>number (95% UI) | 2030 vs 2015<br>Change, % (95% UI) | 2035 vs 2015<br>Change, % (95% UI) | 2030<br>Pr(decrease) | 2035<br>Pr(decrease) |
| **Brazil** | **5,659**<br>(5,263 to 6,062) | **7,233**<br>(6,729 to 7,748) | **7,254**<br>(5,994 to 8,820) | **7,203**<br>(5,548 to 9,426) | **28.3**<br>(7.4 to 53.8) | **27.4**<br>(−0.9 to 64.9) | **0.3%** | **3.0%** |
| **North** | **527**<br>(475 to 582) | **741**<br>(668 to 818) | **811**<br>(651 to 1,016) | **860**<br>(640 to 1,167) | **54.0**<br>(26.4 to 88.6) | **63.1**<br>(23.5 to 117.5) | **<0.1%** | **<0.1%** |
| Acre | **27**<br>(23 to 32) | **37**<br>(31 to 43) | **38**<br>(28 to 51) | **38**<br>(25 to 57) | **38.8**<br>(6.3 to 81.9) | **40.1**<br>(−3.1 to 104.4) | **0.8%** | **3.6%** |
| Amapá | **15**<br>(13 to 17) | **22**<br>(19 to 26) | **24**<br>(18 to 32) | **25**<br>(17 to 37) | **59.1**<br>(24.0 to 104.7) | **66.7**<br>(17.5 to 138.7) | **<0.1%** | **0.2%** |
| Amazonas | **161**<br>(139 to 184) | **234**<br>(202 to 269) | **265**<br>(198 to 355) | **287**<br>(196 to 424) | **64.8**<br>(28.0 to 113.2) | **78.6**<br>(25.4 to 157.4) | **<0.1%** | **<0.1%** |
| Pará | **255**<br>(223 to 290) | **347**<br>(303 to 394) | **371**<br>(272 to 509) | **388**<br>(256 to 590) | **45.5**<br>(9.6 to 94.4) | **52.1**<br>(2.3 to 126.7) | **0.5%** | **1.9%** |
| Rondônia | **37**<br>(31 to 43) | **51**<br>(43 to 60) | **52**<br>(36 to 74) | **51**<br>(32 to 83) | **39.4**<br>(1.8 to 92.5) | **39.0**<br>(−10.0 to 119.3) | **1.9%** | **6.7%** |
| Roraima | **11**<br>(10 to 13) | **21**<br>(18 to 25) | **26**<br>(18 to 36) | **28**<br>(18 to 46) | **125.4**<br>(67.4 to 206.6) | **151.3**<br>(65.6 to 290.2) | **0.0%** | **<0.1%** |
| Tocantins | **20**<br>(17 to 24) | **30**<br>(25 to 35) | **32**<br>(23 to 45) | **34**<br>(21 to 53) | **57.9**<br>(17.0 to 114.8) | **65.0**<br>(7.7 to 156.5) | **0.2%** | **1.2%** |
| **Northeast** | **1,947**<br>(1,784 to 2,111) | **2,285**<br>(2,097 to 2,478) | **2,287**<br>(1,878 to 2,792) | **2,270**<br>(1,737 to 2,982) | **17.6**<br>(−1.6 to 41.0) | **16.7**<br>(−9.3 to 51.0) | **3.7%** | **11.7%** |
| Alagoas | **96**<br>(83 to 110) | **110**<br>(95 to 127) | **104**<br>(78 to 140) | **99**<br>(68 to 146) | **8.2**<br>(−16.0 to 40.6) | **2.7**<br>(−27.6 to 48.1) | **26.9%** | **43.9%** |
| Bahia | **515**<br>(455 to 575) | **588**<br>(519 to 658) | **571**<br>(430 to 758) | **555**<br>(381 to 812) | **11.0**<br>(−14.0 to 44.0) | **8.1**<br>(−24.2 to 55.7) | **20.8%** | **33.1%** |
| Ceará | **293**<br>(257 to 330) | **346**<br>(304 to 390) | **360**<br>(267 to 486) | **366**<br>(246 to 550) | **22.9**<br>(−6.4 to 62.3) | **25.2**<br>(−14.5 to 84.9) | **6.7%** | **12.1%** |
| Maranhão | **251**<br>(217 to 288) | **326**<br>(283 to 375) | **320**<br>(225 to 456) | **311**<br>(195 to 500) | **27.4**<br>(−7.5 to 77.0) | **24.0**<br>(−20.8 to 95.5) | **6.7%** | **16.9%** |
| Paraíba | **97**<br>(83 to 111) | **123**<br>(105 to 141) | **120**<br>(86 to 168) | **118**<br>(76 to 184) | **24.6**<br>(−7.7 to 68.7) | **21.8**<br>(−20.0 to 85.3) | **7.5%** | **17.6%** |
| Pernambuco | **457**<br>(404 to 511) | **492**<br>(434 to 552) | **488**<br>(357 to 673) | **480**<br>(316 to 737) | **6.9**<br>(−19.9 to 44.1) | **5.1**<br>(−29.6 to 58.6) | **32.4%** | **40.2%** |
| Piauí | **92**<br>(78 to 106) | **124**<br>(106 to 144) | **126**<br>(90 to 176) | **125**<br>(80 to 197) | **37.5**<br>(1.9 to 86.4) | **37.1**<br>(−9.8 to 110.4) | **1.9%** | **6.8%** |
| Rio Grande do Norte | **93**<br>(79 to 108) | **111**<br>(95 to 129) | **115**<br>(83 to 159) | **117**<br>(76 to 179) | **24.1**<br>(−6.7 to 65.8) | **25.7**<br>(−15.1 to 88.2) | **6.8%** | **12.6%** |
| Sergipe | **53**<br>(45 to 61) | **64**<br>(55 to 74) | **67**<br>(47 to 97) | **68**<br>(42 to 112) | **26.6**<br>(−8.8 to 77.5) | **28.7**<br>(−18.5 to 106.7) | **7.8%** | **13.8%** |

### **Supplementary Table S4.1** (continued)

TB deaths: modeled levels, forecasts, paired changes, and probabilities.

| | Modeled levels and forecasts | | | | Relative change (+ = increase) | | Probability of decrease | |
| --- | --- | --- | --- | --- | --- | --- | --- | --- |
| **Geographical area** | 2015<br>number (95% UI) | 2023<br>number (95% UI) | 2030<br>number (95% UI) | 2035<br>number (95% UI) | 2030 vs 2015<br>Change, % (95% UI) | 2035 vs 2015<br>Change, % (95% UI) | 2030<br>Pr(decrease) | 2035<br>Pr(decrease) |
| **Southeast** | **2,374**<br>(2,201 to 2,550) | **3,076**<br>(2,850 to 3,309) | **2,994**<br>(2,347 to 3,842) | **2,900**<br>(2,084 to 4,085) | **26.1**<br>(0.1 to 60.0) | **22.3**<br>(−11.5 to 70.9) | **2.4%** | **11.3%** |
| Espírito Santo | **87**<br>(75 to 100) | **126**<br>(109 to 145) | **129**<br>(87 to 191) | **129**<br>(76 to 220) | **48.0**<br>(2.8 to 114.7) | **48.1**<br>(−10.4 to 147.0) | **1.8%** | **6.2%** |
| Minas Gerais | **358**<br>(320 to 399) | **463**<br>(412 to 516) | **456**<br>(324 to 642) | **443**<br>(282 to 706) | **27.3**<br>(−7.5 to 76.3) | **23.8**<br>(−20.1 to 94.7) | **6.7%** | **16.9%** |
| Rio de Janeiro | **886**<br>(799 to 977) | **959**<br>(862 to 1,061) | **903**<br>(649 to 1,261) | **862**<br>(553 to 1,363) | **2.0**<br>(−25.5 to 40.0) | **−2.6**<br>(−36.8 to 51.8) | **44.9%** | **54.8%** |
| São Paulo | **1,042**<br>(947 to 1,141) | **1,526**<br>(1,385 to 1,676) | **1,486**<br>(1,074 to 2,075) | **1,430**<br>(919 to 2,255) | **42.7**<br>(4.4 to 96.6) | **37.5**<br>(−10.8 to 114.5) | **1.3%** | **7.3%** |
| **South** | **547**<br>(498 to 599) | **753**<br>(686 to 825) | **748**<br>(581 to 968) | **736**<br>(523 to 1,040) | **36.9**<br>(8.2 to 74.2) | **34.6**<br>(−3.0 to 88.0) | **0.5%** | **3.8%** |
| Paraná | **175**<br>(154 to 198) | **249**<br>(220 to 283) | **247**<br>(171 to 359) | **242**<br>(148 to 400) | **41.2**<br>(−0.1 to 101.2) | **38.2**<br>(−14.1 to 124.9) | **2.5%** | **8.8%** |
| Rio Grande do Sul | **298**<br>(265 to 333) | **385**<br>(342 to 433) | **371**<br>(271 to 511) | **357**<br>(234 to 546) | **24.8**<br>(−7.0 to 68.3) | **20.0**<br>(−20.0 to 80.7) | **7.0%** | **18.6%** |
| Santa Catarina | **74**<br>(64 to 85) | **117**<br>(102 to 134) | **125**<br>(87 to 179) | **128**<br>(80 to 208) | **69.1**<br>(21.6 to 136.5) | **73.7**<br>(10.4 to 176.4) | **0.1%** | **0.9%** |
| **Central-West** | **264**<br>(238 to 291) | **377**<br>(339 to 416) | **398**<br>(311 to 512) | **409**<br>(293 to 578) | **51.2**<br>(20.7 to 90.8) | **55.2**<br>(13.1 to 115.6) | **<0.1%** | **0.3%** |
| Federal District | **23**<br>(20 to 27) | **31**<br>(26 to 36) | **30**<br>(22 to 42) | **29**<br>(19 to 45) | **31.4**<br>(−1.4 to 76.1) | **27.6**<br>(−14.4 to 91.7) | **3.1%** | **11.2%** |
| Goiás | **84**<br>(74 to 97) | **115**<br>(100 to 132) | **119**<br>(86 to 166) | **121**<br>(78 to 188) | **41.3**<br>(4.7 to 91.6) | **43.1**<br>(−5.4 to 118.3) | **1.2%** | **4.5%** |
| Mato Grosso | **90**<br>(77 to 103) | **130**<br>(112 to 149) | **141**<br>(99 to 202) | **148**<br>(92 to 240) | **57.4**<br>(14.1 to 119.2) | **64.7**<br>(5.4 to 161.1) | **0.3%** | **1.5%** |
| Mato Grosso do Sul | **66**<br>(57 to 76) | **101**<br>(86 to 117) | **104**<br>(71 to 153) | **105**<br>(64 to 177) | **58.0**<br>(11.1 to 126.2) | **60.0**<br>(−1.2 to 163.4) | **0.6%** | **2.8%** |

**Notes.** Changes are paired relative to 2015; positive values indicate increases. Probabilities are posterior probabilities of a lower burden than in 2015 (0.0% or 100.0% indicates none or all of 100,000 trajectories); $< 0.1\%$ and $> 99.9\%$ denote nonzero probabilities below 0.1% and probabilities above 99.9% but below 100%, respectively. No trajectory reached the applicable End TB target in any territory in either horizon for either outcome (estimated probability $< 0.1\%$). The 2030/2035 targets are 80/90% lower incidence rates and 90/95% fewer deaths, respectively. Comparisons exclude HIV-associated TB. UI = 95% uncertainty interval.

### Supplementary Table S4.2

Incidence rate: 2015–2030 – relative scale.

| | % of initial level; positive = increase | | | |
|---|---|---|---|---|
| **Geographical area** | Age composition<br>(95% UI) | Geographic composition<br>(95% UI) | Age-specific rates<br>(95% UI) | Total change<br>(95% UI) |
| **Brazil** | **5.6**<br>(2.9 to 8.5) | **−0.3**<br>(−0.4 to −0.2) | **−0.5**<br>(−8.4 to 8.2) | **4.9**<br>(−2.7 to 13.2) |
| **North** | **10.3**<br>(7.0 to 13.8) | **2.0**<br>(1.8 to 2.3) | **13.9**<br>(0.5 to 29.5) | **26.3**<br>(13.2 to 41.5) |
| Acre | **13.8**<br>(10.3 to 17.4) | — | **10.6**<br>(−8.3 to 34.3) | **24.5**<br>(5.4 to 48.1) |
| Amapá | **13.2**<br>(8.6 to 18.1) | — | **28.6**<br>(0.6 to 67.6) | **42.0**<br>(14.0 to 80.4) |
| Amazonas | **12.5**<br>(9.4 to 15.9) | — | **32.7**<br>(8.9 to 62.1) | **45.3**<br>(21.5 to 74.6) |
| Pará | **10.0**<br>(6.7 to 13.4) | — | **−3.8**<br>(−18.8 to 14.1) | **6.2**<br>(−8.6 to 23.7) |
| Rondônia | **11.7**<br>(7.4 to 16.3) | — | **14.3**<br>(−10.1 to 45.7) | **26.1**<br>(1.3 to 57.7) |
| Roraima | **8.1**<br>(4.9 to 11.4) | — | **12.4**<br>(−11.1 to 42.4) | **20.6**<br>(−3.0 to 50.3) |
| Tocantins | **12.2**<br>(7.9 to 16.7) | — | **19.9**<br>(−12.9 to 65.4) | **32.2**<br>(−0.6 to 77.5) |
| **Northeast** | **7.8**<br>(4.8 to 10.9) | **−0.01**<br>(−0.10 to 0.07) | **−5.4**<br>(−14.6 to 4.9) | **2.5**<br>(−6.3 to 12.2) |
| Alagoas | **8.9**<br>(5.8 to 12.2) | — | **−8.5**<br>(−23.2 to 9.3) | **0.4**<br>(−14.3 to 18.0) |
| Bahia | **7.8**<br>(4.3 to 11.5) | — | **−1.7**<br>(−19.2 to 20.1) | **6.2**<br>(−11.1 to 27.6) |
| Ceará | **6.4**<br>(3.4 to 9.4) | — | **−15.9**<br>(−27.0 to −3.1) | **−9.5**<br>(−20.5 to 3.0) |
| Maranhão | **10.9**<br>(7.4 to 14.7) | — | **8.3**<br>(−15.5 to 38.6) | **19.3**<br>(−4.6 to 49.5) |
| Paraíba | **6.8**<br>(3.9 to 9.8) | — | **−4.7**<br>(−21.7 to 16.1) | **2.1**<br>(−15.1 to 23.3) |
| Pernambuco | **6.6**<br>(4.0 to 9.4) | — | **−12.5**<br>(−24.1 to 0.7) | **−5.9**<br>(−17.3 to 7.1) |
| Piauí | **10.0**<br>(6.4 to 13.6) | — | **7.7**<br>(−17.7 to 41.4) | **17.8**<br>(−7.4 to 50.8) |
| Rio Grande do Norte | **8.3**<br>(5.0 to 11.6) | — | **−7.1**<br>(−22.0 to 11.0) | **1.3**<br>(−13.7 to 19.1) |
| Sergipe | **9.3**<br>(5.9 to 13.0) | — | **−3.7**<br>(−19.8 to 15.8) | **5.6**<br>(−10.5 to 25.2) |

#### **Supplementary Table S4.2** (continued)

Incidence rate: 2015–2030 – relative scale.

| | % of initial level; positive = increase | | | |
|---|---|---|---|---|
| **Geographical area** | Age composition<br>(95% UI) | Geographic composition<br>(95% UI) | Age-specific rates<br>(95% UI) | Total change<br>(95% UI) |
| **Southeast** | **4.3**<br>(1.7 to 7.0) | **−1.1**<br>(−1.2 to −1.0) | **−0.5**<br>(−10.6 to 11.0) | **2.7**<br>(−7.3 to 14.2) |
| Espírito Santo | **6.2**<br>(3.0 to 9.6) | — | **−6.2**<br>(−21.8 to 12.9) | **−0.1**<br>(−16.0 to 19.9) |
| Minas Gerais | **6.6**<br>(3.4 to 9.9) | — | **10.8**<br>(−13.4 to 42.8) | **17.4**<br>(−6.8 to 49.3) |
| Rio de Janeiro | **3.4**<br>(0.9 to 6.1) | — | **7.8**<br>(−5.6 to 23.4) | **11.2**<br>(−2.0 to 26.7) |
| São Paulo | **3.7**<br>(1.1 to 6.4) | — | **−9.2**<br>(−22.9 to 7.3) | **−5.6**<br>(−19.3 to 11.2) |
| **South** | **4.2**<br>(1.8 to 6.8) | **−2.2**<br>(−2.5 to −1.9) | **−5.7**<br>(−16.0 to 6.1) | **−3.7**<br>(−14.0 to 8.2) |
| Paraná | **5.6**<br>(2.9 to 8.4) | — | **6.9**<br>(−14.3 to 33.8) | **12.4**<br>(−8.9 to 39.6) |
| Rio Grande do Sul | **3.3**<br>(0.8 to 6.1) | — | **−10.4**<br>(−23.1 to 4.9) | **−7.1**<br>(−19.7 to 8.4) |
| Santa Catarina | **3.4**<br>(0.8 to 6.0) | — | **−13.6**<br>(−25.3 to 0.4) | **−10.3**<br>(−22.0 to 4.1) |
| **Central-West** | **6.8**<br>(3.7 to 10.1) | **0.6**<br>(0.4 to 0.9) | **6.1**<br>(−8.1 to 23.5) | **13.6**<br>(−0.4 to 30.8) |
| Federal District | **9.0**<br>(4.2 to 13.9) | — | **14.0**<br>(−13.9 to 53.6) | **23.1**<br>(−4.4 to 62.0) |
| Goiás | **7.8**<br>(4.0 to 11.8) | — | **23.9**<br>(−8.2 to 68.8) | **31.7**<br>(−0.5 to 76.7) |
| Mato Grosso | **5.7**<br>(3.0 to 8.6) | — | **−5.4**<br>(−20.6 to 13.1) | **0.3**<br>(−14.7 to 18.6) |
| Mato Grosso do Sul | **5.8**<br>(3.3 to 8.4) | — | **−3.5**<br>(−18.7 to 15.1) | **2.2**<br>(−12.9 to 20.8) |

**Notes.** Components are accounting contributions, not causal effects (see Eq. S1.3). Geographic composition does not apply to individual federative units (—). Totals are summarized from paired posterior changes, not reconstructed from component medians. Relative contributions are expressed as percentages of the modeled initial level of each window. UI = 95% uncertainty interval.

### Supplementary Table S4.2

Incidence rate: 2015–2030 – absolute scale.

| | Cases per 100,000 persons; positive = increase | | | |
| --- | --- | --- | --- | --- |
| **Geographical area** | Age composition<br>(95% UI) | Geographic composition<br>(95% UI) | Age-specific rates<br>(95% UI) | Total change<br>(95% UI) |
| **Brazil** | **1.8**<br>(1.0 to 2.7) | **−0.1**<br>(−0.1 to −0.1) | **−0.1**<br>(−2.7 to 2.7) | **1.6**<br>(−0.9 to 4.3) |
| **North** | **4.2**<br>(2.9 to 5.6) | **0.8**<br>(0.7 to 1.0) | **5.7**<br>(0.2 to 12.4) | **10.7**<br>(5.3 to 17.4) |
| Acre | **6.3**<br>(4.7 to 8.1) | — | **4.9**<br>(−3.8 to 16.1) | **11.2**<br>(2.5 to 22.5) |
| Amapá | **4.8**<br>(3.2 to 6.5) | — | **10.4**<br>(0.2 to 25.1) | **15.2**<br>(5.0 to 29.9) |
| Amazonas | **8.2**<br>(6.2 to 10.3) | — | **21.4**<br>(5.7 to 41.8) | **29.6**<br>(13.8 to 50.1) |
| Pará | **3.8**<br>(2.5 to 5.0) | — | **−1.4**<br>(−7.1 to 5.4) | **2.3**<br>(−3.2 to 9.1) |
| Rondônia | **2.9**<br>(1.8 to 3.9) | — | **3.5**<br>(−2.5 to 11.4) | **6.4**<br>(0.3 to 14.4) |
| Roraima | **2.7**<br>(1.6 to 3.8) | — | **4.1**<br>(−3.6 to 14.2) | **6.7**<br>(−1.0 to 16.8) |
| Tocantins | **2.0**<br>(1.3 to 2.7) | — | **3.3**<br>(−2.1 to 10.9) | **5.3**<br>(−0.1 to 12.9) |
| **Northeast** | **2.5**<br>(1.6 to 3.5) | **−0.005**<br>(−0.031 to 0.023) | **−1.7**<br>(−4.7 to 1.6) | **0.8**<br>(−2.1 to 4.0) |
| Alagoas | **2.5**<br>(1.7 to 3.4) | — | **−2.4**<br>(−6.6 to 2.7) | **0.1**<br>(−4.1 to 5.2) |
| Bahia | **2.5**<br>(1.4 to 3.6) | — | **−0.5**<br>(−6.0 to 6.4) | **1.9**<br>(−3.5 to 8.7) |
| Ceará | **2.3**<br>(1.3 to 3.4) | — | **−5.8**<br>(−9.9 to −1.1) | **−3.4**<br>(−7.5 to 1.1) |
| Maranhão | **3.3**<br>(2.3 to 4.4) | — | **2.5**<br>(−4.7 to 11.9) | **5.8**<br>(−1.4 to 15.2) |
| Paraíba | **1.8**<br>(1.1 to 2.6) | — | **−1.3**<br>(−5.9 to 4.4) | **0.6**<br>(−4.1 to 6.3) |
| Pernambuco | **2.7**<br>(1.6 to 3.7) | — | **−5.0**<br>(−9.8 to 0.3) | **−2.4**<br>(−7.0 to 2.9) |
| Piauí | **2.8**<br>(1.8 to 3.8) | — | **2.2**<br>(−5.0 to 11.8) | **5.0**<br>(−2.1 to 14.5) |
| Rio Grande do Norte | **2.5**<br>(1.5 to 3.4) | — | **−2.1**<br>(−6.6 to 3.3) | **0.4**<br>(−4.1 to 5.7) |
| Sergipe | **2.4**<br>(1.6 to 3.3) | — | **−1.0**<br>(−5.2 to 4.2) | **1.5**<br>(−2.8 to 6.6) |

#### **Supplementary Table S4.2** (continued)

Incidence rate: 2015–2030 – absolute scale.

| | Cases per 100,000 persons; positive = increase | | | |
|---|---|---|---|---|
| **Geographical area** | Age composition<br>(95% UI) | Geographic composition<br>(95% UI) | Age-specific rates<br>(95% UI) | Total change<br>(95% UI) |
| **Southeast** | **1.4**<br>(0.6 to 2.3) | **−0.4**<br>(−0.4 to −0.3) | **−0.2**<br>(−3.6 to 3.8) | **0.9**<br>(−2.5 to 4.8) |
| Espírito Santo | **1.7**<br>(0.9 to 2.6) | — | **−1.7**<br>(−6.1 to 3.6) | **−0.02**<br>(−4.51 to 5.51) |
| Minas Gerais | **1.3**<br>(0.7 to 2.0) | — | **2.2**<br>(−2.7 to 8.8) | **3.5**<br>(−1.4 to 10.1) |
| Rio de Janeiro | **1.9**<br>(0.5 to 3.4) | — | **4.4**<br>(−3.2 to 13.5) | **6.3**<br>(−1.1 to 15.3) |
| São Paulo | **1.2**<br>(0.4 to 2.0) | — | **−2.9**<br>(−7.4 to 2.4) | **−1.8**<br>(−6.3 to 3.6) |
| **South** | **1.2**<br>(0.5 to 1.8) | **−0.6**<br>(−0.7 to −0.5) | **−1.5**<br>(−4.4 to 1.7) | **−1.0**<br>(−3.9 to 2.2) |
| Paraná | **1.1**<br>(0.6 to 1.7) | — | **1.4**<br>(−2.9 to 6.9) | **2.5**<br>(−1.8 to 8.1) |
| Rio Grande do Sul | **1.2**<br>(0.3 to 2.2) | — | **−3.9**<br>(−8.8 to 1.8) | **−2.6**<br>(−7.6 to 3.1) |
| Santa Catarina | **0.7**<br>(0.2 to 1.3) | — | **−3.0**<br>(−5.7 to 0.1) | **−2.3**<br>(−5.0 to 0.9) |
| **Central-West** | **1.5**<br>(0.8 to 2.2) | **0.1**<br>(0.1 to 0.2) | **1.4**<br>(−1.8 to 5.3) | **3.0**<br>(−0.1 to 7.0) |
| Federal District | **1.4**<br>(0.7 to 2.1) | — | **2.2**<br>(−2.1 to 8.5) | **3.6**<br>(−0.7 to 9.7) |
| Goiás | **1.1**<br>(0.6 to 1.7) | — | **3.4**<br>(−1.2 to 10.1) | **4.6**<br>(−0.1 to 11.3) |
| Mato Grosso | **2.1**<br>(1.1 to 3.1) | — | **−2.0**<br>(−7.6 to 4.8) | **0.1**<br>(−5.4 to 6.9) |
| Mato Grosso do Sul | **1.7**<br>(1.0 to 2.5) | — | **−1.1**<br>(−5.7 to 4.6) | **0.7**<br>(−3.9 to 6.4) |

**Notes.** Components are accounting contributions, not causal effects (see Eq. S1.3). Geographic composition does not apply to individual federative units (—). Totals are summarized from paired posterior changes, not reconstructed from component medians. Absolute contributions are in cases per 100,000 persons. UI = 95% uncertainty interval.

### Supplementary Table S4.2

Incidence rate: 2026–2030 – relative scale.

| | % of initial level; positive = increase | | | |
|---|---|---|---|---|
| **Geographical area** | Age composition<br>(95% UI) | Geographic composition<br>(95% UI) | Age-specific rates<br>(95% UI) | Total change<br>(95% UI) |
| **Brazil** | **1.2**<br>(0.5 to 1.9) | **0.03**<br>(−0.04 to 0.10) | **−3.1**<br>(−8.1 to 2.2) | **−1.9**<br>(−6.8 to 3.4) |
| **North** | **2.1**<br>(1.3 to 2.9) | **0.5**<br>(0.4 to 0.7) | **−0.7**<br>(−8.1 to 7.6) | **1.9**<br>(−5.5 to 10.2) |
| Acre | **3.0**<br>(1.9 to 4.1) | — | **−3.2**<br>(−13.8 to 9.3) | **−0.2**<br>(−10.7 to 12.1) |
| Amapá | **2.9**<br>(1.7 to 4.1) | — | **−1.8**<br>(−15.9 to 16.9) | **1.1**<br>(−12.9 to 19.6) |
| Amazonas | **2.6**<br>(1.7 to 3.5) | — | **3.1**<br>(−9.2 to 17.5) | **5.7**<br>(−6.6 to 20.0) |
| Pará | **2.0**<br>(1.1 to 3.0) | — | **−3.8**<br>(−13.2 to 7.0) | **−1.8**<br>(−11.2 to 8.9) |
| Rondônia | **2.5**<br>(1.5 to 3.5) | — | **−3.7**<br>(−17.3 to 12.7) | **−1.2**<br>(−14.8 to 15.2) |
| Roraima | **2.3**<br>(1.2 to 3.3) | — | **−4.4**<br>(−18.0 to 11.8) | **−2.1**<br>(−15.8 to 14.1) |
| Tocantins | **2.3**<br>(1.2 to 3.4) | — | **−5.0**<br>(−22.4 to 17.2) | **−2.7**<br>(−20.0 to 19.3) |
| **Northeast** | **1.6**<br>(0.8 to 2.4) | **0.01**<br>(−0.03 to 0.06) | **−5.1**<br>(−10.8 to 1.2) | **−3.5**<br>(−9.1 to 2.7) |
| Alagoas | **1.6**<br>(0.6 to 2.6) | — | **−5.7**<br>(−15.0 to 5.2) | **−4.1**<br>(−13.4 to 6.7) |
| Bahia | **1.3**<br>(0.4 to 2.3) | — | **−5.2**<br>(−16.2 to 8.0) | **−3.8**<br>(−14.8 to 9.2) |
| Ceará | **1.4**<br>(0.5 to 2.3) | — | **−6.6**<br>(−14.5 to 2.2) | **−5.2**<br>(−13.0 to 3.5) |
| Maranhão | **2.4**<br>(1.4 to 3.4) | — | **−4.0**<br>(−18.0 to 12.8) | **−1.6**<br>(−15.5 to 15.1) |
| Paraíba | **1.5**<br>(0.7 to 2.4) | — | **−4.5**<br>(−15.8 to 8.6) | **−3.0**<br>(−14.4 to 10.2) |
| Pernambuco | **1.5**<br>(0.8 to 2.3) | — | **−5.9**<br>(−13.8 to 3.0) | **−4.3**<br>(−12.2 to 4.4) |
| Piauí | **1.4**<br>(0.4 to 2.5) | — | **−4.7**<br>(−19.7 to 13.9) | **−3.3**<br>(−18.1 to 15.0) |
| Rio Grande do Norte | **1.8**<br>(0.9 to 2.7) | — | **−5.6**<br>(−15.3 to 5.6) | **−3.8**<br>(−13.4 to 7.3) |
| Sergipe | **2.0**<br>(1.1 to 3.0) | — | **−5.0**<br>(−15.3 to 6.7) | **−2.9**<br>(−13.2 to 8.7) |

#### **Supplementary Table S4.2** (continued)

Incidence rate: 2026–2030 – relative scale.

| | % of initial level; positive = increase | | | |
|---|---|---|---|---|
| **Geographical area** | Age composition<br>(95% UI) | Geographic composition<br>(95% UI) | Age-specific rates<br>(95% UI) | Total change<br>(95% UI) |
| **Southeast** | **1.0**<br>(0.3 to 1.7) | **−0.2**<br>(−0.2 to −0.1) | **−2.3**<br>(−9.0 to 5.2) | **−1.5**<br>(−8.2 to 6.0) |
| Espírito Santo | **1.5**<br>(0.7 to 2.5) | — | **−4.7**<br>(−15.1 to 7.3) | **−3.2**<br>(−13.7 to 9.1) |
| Minas Gerais | **1.0**<br>(0.1 to 1.8) | — | **−3.8**<br>(−18.3 to 13.9) | **−2.8**<br>(−17.3 to 14.8) |
| Rio de Janeiro | **0.9**<br>(0.1 to 1.7) | — | **0.6**<br>(−8.0 to 10.2) | **1.4**<br>(−7.2 to 11.1) |
| São Paulo | **0.9**<br>(0.1 to 1.7) | — | **−3.9**<br>(−13.8 to 7.5) | **−3.0**<br>(−12.9 to 8.4) |
| **South** | **1.0**<br>(0.3 to 1.7) | **−0.5**<br>(−0.7 to −0.4) | **−4.1**<br>(−11.0 to 3.7) | **−3.6**<br>(−10.5 to 4.2) |
| Paraná | **1.2**<br>(0.5 to 1.9) | — | **−3.5**<br>(−16.5 to 11.9) | **−2.3**<br>(−15.4 to 13.1) |
| Rio Grande do Sul | **0.7**<br>(−0.1 to 1.6) | — | **−4.3**<br>(−13.2 to 5.8) | **−3.6**<br>(−12.4 to 6.5) |
| Santa Catarina | **0.7**<br>(−0.1 to 1.6) | — | **−5.0**<br>(−13.4 to 4.6) | **−4.3**<br>(−12.7 to 5.4) |
| **Central-West** | **1.4**<br>(0.7 to 2.2) | **0.2**<br>(0.1 to 0.3) | **−4.6**<br>(−12.9 to 5.5) | **−2.9**<br>(−11.3 to 7.1) |
| Federal District | **1.7**<br>(0.5 to 3.0) | — | **−6.4**<br>(−21.9 to 14.2) | **−4.6**<br>(−19.9 to 15.5) |
| Goiás | **1.5**<br>(0.6 to 2.5) | — | **−4.6**<br>(−21.8 to 17.4) | **−3.1**<br>(−20.2 to 18.9) |
| Mato Grosso | **1.1**<br>(0.3 to 1.9) | — | **−4.5**<br>(−14.5 to 7.2) | **−3.4**<br>(−13.4 to 8.1) |
| Mato Grosso do Sul | **1.5**<br>(0.9 to 2.2) | — | **−5.0**<br>(−14.8 to 6.4) | **−3.5**<br>(−13.3 to 7.9) |

**Notes.** Components are accounting contributions, not causal effects (see Eq. S1.3). Geographic composition does not apply to individual federative units (—). Totals are summarized from paired posterior changes, not reconstructed from component medians. Relative contributions are expressed as percentages of the modeled initial level of each window. UI = 95% uncertainty interval.

### Supplementary Table S4.2

Incidence rate: 2026–2030 – absolute scale.

| | Cases per 100,000 persons; positive = increase | | | |
|---|---|---|---|---|
| **Geographical area** | Age composition<br>(95% UI) | Geographic composition<br>(95% UI) | Age-specific rates<br>(95% UI) | Total change<br>(95% UI) |
| **Brazil** | **0.4**<br>(0.2 to 0.6) | **0.01**<br>(−0.01 to 0.03) | **−1.1**<br>(−2.8 to 0.8) | **−0.6**<br>(−2.3 to 1.2) |
| **North** | **1.0**<br>(0.7 to 1.5) | **0.3**<br>(0.2 to 0.4) | **−0.4**<br>(−4.0 to 4.0) | **0.9**<br>(−2.7 to 5.4) |
| Acre | **1.7**<br>(1.1 to 2.4) | — | **−1.9**<br>(−7.7 to 5.6) | **−0.1**<br>(−6.0 to 7.4) |
| Amapá | **1.5**<br>(0.9 to 2.1) | — | **−0.9**<br>(−7.8 to 9.2) | **0.6**<br>(−6.3 to 10.7) |
| Amazonas | **2.3**<br>(1.6 to 3.1) | — | **2.8**<br>(−8.0 to 16.6) | **5.1**<br>(−5.7 to 19.1) |
| Pará | **0.8**<br>(0.4 to 1.2) | — | **−1.5**<br>(−5.3 to 3.0) | **−0.7**<br>(−4.5 to 3.8) |
| Rondônia | **0.8**<br>(0.5 to 1.1) | — | **−1.1**<br>(−5.2 to 4.3) | **−0.4**<br>(−4.4 to 5.1) |
| Roraima | **0.9**<br>(0.5 to 1.4) | — | **−1.8**<br>(−7.0 to 5.1) | **−0.8**<br>(−6.2 to 6.0) |
| Tocantins | **0.5**<br>(0.3 to 0.8) | — | **−1.1**<br>(−4.8 to 4.2) | **−0.6**<br>(−4.3 to 4.7) |
| **Northeast** | **0.5**<br>(0.3 to 0.8) | **0.004**<br>(−0.011 to 0.020) | **−1.8**<br>(−3.7 to 0.4) | **−1.2**<br>(−3.1 to 0.9) |
| Alagoas | **0.5**<br>(0.2 to 0.8) | — | **−1.7**<br>(−4.3 to 1.6) | **−1.2**<br>(−3.9 to 2.1) |
| Bahia | **0.5**<br>(0.1 to 0.8) | — | **−1.8**<br>(−5.4 to 2.9) | **−1.3**<br>(−5.0 to 3.4) |
| Ceará | **0.5**<br>(0.2 to 0.8) | — | **−2.3**<br>(−4.9 to 0.8) | **−1.8**<br>(−4.4 to 1.3) |
| Maranhão | **0.9**<br>(0.5 to 1.2) | — | **−1.4**<br>(−6.3 to 5.0) | **−0.6**<br>(−5.4 to 5.9) |
| Paraíba | **0.4**<br>(0.2 to 0.7) | — | **−1.3**<br>(−4.4 to 2.6) | **−0.9**<br>(−4.0 to 3.1) |
| Pernambuco | **0.6**<br>(0.3 to 0.9) | — | **−2.3**<br>(−5.4 to 1.2) | **−1.7**<br>(−4.8 to 1.8) |
| Piauí | **0.5**<br>(0.1 to 0.8) | — | **−1.6**<br>(−6.5 to 5.1) | **−1.1**<br>(−5.9 to 5.5) |
| Rio Grande do Norte | **0.5**<br>(0.3 to 0.8) | — | **−1.7**<br>(−4.6 to 1.8) | **−1.2**<br>(−4.1 to 2.4) |
| Sergipe | **0.6**<br>(0.3 to 0.8) | — | **−1.4**<br>(−4.2 to 2.0) | **−0.8**<br>(−3.6 to 2.6) |

#### Supplementary Table S4.2 (continued)

Incidence rate: 2026–2030 – absolute scale.

| | Cases per 100,000 persons; positive = increase | | | |
| --- | --- | --- | --- | --- |
| **Geographical area** | Age composition<br>(95% UI) | Geographic composition<br>(95% UI) | Age-specific rates<br>(95% UI) | Total change<br>(95% UI) |
| **Southeast** | **0.3**<br>(0.1 to 0.6) | **−0.06**<br>(−0.08 to −0.04) | **−0.8**<br>(−3.1 to 1.9) | **−0.5**<br>(−2.9 to 2.2) |
| Espírito Santo | **0.4**<br>(0.2 to 0.7) | — | **−1.3**<br>(−4.2 to 2.2) | **−0.9**<br>(−3.8 to 2.7) |
| Minas Gerais | **0.24**<br>(0.03 to 0.45) | — | **−0.9**<br>(−4.3 to 3.6) | **−0.7**<br>(−4.1 to 3.9) |
| Rio de Janeiro | **0.55**<br>(0.04 to 1.03) | — | **0.3**<br>(−4.9 to 6.6) | **0.9**<br>(−4.4 to 7.2) |
| São Paulo | **0.28**<br>(0.05 to 0.53) | — | **−1.2**<br>(−4.2 to 2.4) | **−0.9**<br>(−3.9 to 2.7) |
| **South** | **0.3**<br>(0.1 to 0.5) | **−0.1**<br>(−0.2 to −0.1) | **−1.1**<br>(−2.9 to 1.1) | **−1.0**<br>(−2.8 to 1.2) |
| Paraná | **0.3**<br>(0.1 to 0.5) | — | **−0.8**<br>(−3.7 to 2.9) | **−0.5**<br>(−3.4 to 3.3) |
| Rio Grande do Sul | **0.27**<br>(−0.04 to 0.57) | — | **−1.6**<br>(−4.6 to 2.2) | **−1.3**<br>(−4.4 to 2.5) |
| Santa Catarina | **0.15**<br>(−0.03 to 0.33) | — | **−1.0**<br>(−2.7 to 1.0) | **−0.9**<br>(−2.6 to 1.2) |
| **Central-West** | **0.4**<br>(0.2 to 0.6) | **0.06**<br>(0.03 to 0.09) | **−1.2**<br>(−3.3 to 1.5) | **−0.8**<br>(−2.9 to 1.9) |
| Federal District | **0.3**<br>(0.1 to 0.6) | — | **−1.3**<br>(−4.2 to 3.1) | **−0.9**<br>(−3.9 to 3.3) |
| Goiás | **0.3**<br>(0.1 to 0.5) | — | **−0.9**<br>(−4.1 to 3.7) | **−0.6**<br>(−3.8 to 4.0) |
| Mato Grosso | **0.4**<br>(0.1 to 0.7) | — | **−1.7**<br>(−5.4 to 2.9) | **−1.3**<br>(−5.0 to 3.3) |
| Mato Grosso do Sul | **0.5**<br>(0.3 to 0.7) | — | **−1.6**<br>(−4.7 to 2.1) | **−1.1**<br>(−4.2 to 2.6) |

**Notes.** Components are accounting contributions, not causal effects (see Eq. S1.3). Geographic composition does not apply to individual federative units (—). Totals are summarized from paired posterior changes, not reconstructed from component medians. Absolute contributions are in cases per 100,000 persons. UI = 95% uncertainty interval.

### Supplementary Table S4.2

Incidence rate: 2026–2035 – relative scale.

| | % of initial level; positive = increase | | | |
|---|---|---|---|---|
| **Geographical area** | Age composition<br>(95% UI) | Geographic composition<br>(95% UI) | Age-specific rates<br>(95% UI) | Total change<br>(95% UI) |
| **Brazil** | **2.4**<br>(1.0 to 3.9) | **0.1**<br>(−0.1 to 0.2) | **−6.7**<br>(−16.3 to 4.5) | **−4.2**<br>(−13.8 to 6.8) |
| **North** | **4.0**<br>(2.1 to 6.0) | **1.2**<br>(0.8 to 1.5) | **−1.0**<br>(−15.6 to 17.1) | **4.2**<br>(−10.3 to 22.2) |
| Acre | **5.9**<br>(3.2 to 8.4) | — | **−6.9**<br>(−27.0 to 21.7) | **−1.0**<br>(−21.0 to 27.0) |
| Amapá | **6.0**<br>(3.2 to 8.9) | — | **−3.3**<br>(−30.1 to 42.2) | **2.8**<br>(−23.6 to 47.0) |
| Amazonas | **5.2**<br>(3.1 to 7.5) | — | **7.2**<br>(−16.5 to 39.2) | **12.5**<br>(−11.2 to 44.3) |
| Pará | **3.6**<br>(1.2 to 5.9) | — | **−8.0**<br>(−26.1 to 15.6) | **−4.4**<br>(−22.2 to 18.6) |
| Rondônia | **5.2**<br>(3.0 to 7.6) | — | **−8.9**<br>(−34.3 to 28.3) | **−3.7**<br>(−29.3 to 33.5) |
| Roraima | **5.4**<br>(3.0 to 7.9) | — | **−9.0**<br>(−34.5 to 28.0) | **−3.6**<br>(−29.5 to 33.5) |
| Tocantins | **5.0**<br>(2.3 to 7.8) | — | **−11.6**<br>(−43.0 to 40.5) | **−6.5**<br>(−38.2 to 45.3) |
| **Northeast** | **2.9**<br>(1.2 to 4.6) | **0.005**<br>(−0.113 to 0.122) | **−10.7**<br>(−21.7 to 2.6) | **−7.8**<br>(−18.7 to 5.2) |
| Alagoas | **3.1**<br>(0.9 to 5.3) | — | **−12.6**<br>(−30.5 to 11.2) | **−9.5**<br>(−27.2 to 13.9) |
| Bahia | **2.3**<br>(0.2 to 4.5) | — | **−11.4**<br>(−31.8 to 17.1) | **−9.0**<br>(−28.9 to 18.7) |
| Ceará | **2.7**<br>(0.7 to 4.6) | — | **−13.6**<br>(−28.5 to 4.9) | **−11.0**<br>(−25.7 to 7.2) |
| Maranhão | **4.2**<br>(1.7 to 6.8) | — | **−8.7**<br>(−35.0 to 30.2) | **−4.4**<br>(−30.4 to 33.8) |
| Paraíba | **2.9**<br>(1.0 to 4.9) | — | **−10.1**<br>(−31.0 to 18.3) | **−7.2**<br>(−28.3 to 21.4) |
| Pernambuco | **2.7**<br>(1.1 to 4.4) | — | **−12.2**<br>(−27.1 to 6.5) | **−9.4**<br>(−24.3 to 8.9) |
| Piauí | **2.54**<br>(−0.01 to 4.92) | — | **−10.6**<br>(−37.4 to 31.1) | **−8.0**<br>(−34.3 to 32.5) |
| Rio Grande do Norte | **3.3**<br>(1.3 to 5.3) | — | **−12.1**<br>(−29.6 to 11.4) | **−8.8**<br>(−26.3 to 14.4) |
| Sergipe | **3.9**<br>(1.8 to 6.0) | — | **−11.1**<br>(−29.8 to 13.3) | **−7.3**<br>(−25.9 to 17.0) |

### **Supplementary Table S4.2** (continued)

Incidence rate: 2026–2035 – relative scale.

| | % of initial level; positive = increase | | | |
| --- | --- | --- | --- | --- |
| **Geographical area** | Age composition<br>(95% UI) | Geographic composition<br>(95% UI) | Age-specific rates<br>(95% UI) | Total change<br>(95% UI) |
| **Southeast** | **1.9**<br>(0.5 to 3.5) | **−0.3**<br>(−0.5 to −0.2) | **−5.1**<br>(−18.1 to 10.9) | **−3.5**<br>(−16.5 to 12.5) |
| Espírito Santo | **3.4**<br>(1.6 to 5.5) | — | **−11.0**<br>(−29.9 to 14.2) | **−7.6**<br>(−26.9 to 18.3) |
| Minas Gerais | **1.88**<br>(−0.01 to 3.77) | — | **−9.7**<br>(−35.4 to 29.0) | **−7.8**<br>(−33.4 to 30.6) |
| Rio de Janeiro | **2.0**<br>(0.4 to 3.7) | — | **1.2**<br>(−15.8 to 22.6) | **3.2**<br>(−13.8 to 24.6) |
| São Paulo | **1.7**<br>(0.2 to 3.4) | — | **−8.7**<br>(−27.2 to 16.1) | **−7.0**<br>(−25.6 to 18.0) |
| **South** | **2.2**<br>(0.7 to 3.6) | **−1.1**<br>(−1.6 to −0.7) | **−9.4**<br>(−22.2 to 6.8) | **−8.3**<br>(−21.1 to 7.8) |
| Paraná | **2.4**<br>(0.9 to 4.0) | — | **−9.3**<br>(−32.7 to 24.3) | **−6.8**<br>(−30.4 to 26.7) |
| Rio Grande do Sul | **1.8**<br>(0.1 to 3.5) | — | **−9.7**<br>(−25.8 to 11.1) | **−7.9**<br>(−24.1 to 13.2) |
| Santa Catarina | **2.0**<br>(0.2 to 3.8) | — | **−11.5**<br>(−26.8 to 8.4) | **−9.5**<br>(−25.1 to 10.7) |
| **Central-West** | **2.9**<br>(1.3 to 4.5) | **0.6**<br>(0.2 to 0.9) | **−10.0**<br>(−25.6 to 11.7) | **−6.6**<br>(−22.1 to 15.0) |
| Federal District | **2.93**<br>(0.04 to 5.72) | — | **−14.6**<br>(−40.6 to 28.9) | **−11.6**<br>(−36.9 to 30.4) |
| Goiás | **3.1**<br>(1.0 to 5.3) | — | **−10.8**<br>(−40.9 to 38.8) | **−7.6**<br>(−37.6 to 41.5) |
| Mato Grosso | **2.4**<br>(0.8 to 4.1) | — | **−9.8**<br>(−28.0 to 15.0) | **−7.3**<br>(−25.4 to 17.0) |
| Mato Grosso do Sul | **3.4**<br>(2.0 to 4.8) | — | **−10.9**<br>(−29.1 to 13.3) | **−7.5**<br>(−25.8 to 16.6) |

**Notes.** Components are accounting contributions, not causal effects (see Eq. S1.3). Geographic composition does not apply to individual federative units (—). Totals are summarized from paired posterior changes, not reconstructed from component medians. Relative contributions are expressed as percentages of the modeled initial level of each window. UI = 95% uncertainty interval.

### Supplementary Table S4.2

Incidence rate: 2026–2035 – absolute scale.

| | Cases per 100,000 persons; positive = increase | | | |
| --- | --- | --- | --- | --- |
| **Geographical area** | Age composition<br>(95% UI) | Geographic composition<br>(95% UI) | Age-specific rates<br>(95% UI) | Total change<br>(95% UI) |
| **Brazil** | **0.8**<br>(0.4 to 1.3) | **0.02**<br>(−0.05 to 0.08) | **−2.3**<br>(−5.6 to 1.6) | **−1.5**<br>(−4.8 to 2.4) |
| **North** | **2.0**<br>(1.1 to 3.0) | **0.6**<br>(0.4 to 0.8) | **−0.5**<br>(−7.8 to 9.0) | **2.1**<br>(−5.2 to 11.7) |
| Acre | **3.3**<br>(1.9 to 4.9) | — | **−3.9**<br>(−15.2 to 13.0) | **−0.6**<br>(−11.9 to 16.2) |
| Amapá | **3.1**<br>(1.7 to 4.4) | — | **−1.7**<br>(−14.9 to 22.8) | **1.4**<br>(−11.7 to 25.4) |
| Amazonas | **4.7**<br>(2.9 to 6.7) | — | **6.5**<br>(−14.4 to 37.1) | **11.2**<br>(−9.8 to 41.9) |
| Pará | **1.5**<br>(0.5 to 2.4) | — | **−3.3**<br>(−10.5 to 6.6) | **−1.8**<br>(−8.9 to 7.9) |
| Rondônia | **1.6**<br>(1.0 to 2.4) | — | **−2.8**<br>(−10.5 to 9.3) | **−1.1**<br>(−8.9 to 11.0) |
| Roraima | **2.1**<br>(1.2 to 3.2) | — | **−3.6**<br>(−13.5 to 11.8) | **−1.4**<br>(−11.5 to 14.2) |
| Tocantins | **1.1**<br>(0.5 to 1.8) | — | **−2.6**<br>(−9.3 to 9.7) | **−1.4**<br>(−8.2 to 10.8) |
| **Northeast** | **1.0**<br>(0.4 to 1.5) | **0.002**<br>(−0.039 to 0.043) | **−3.7**<br>(−7.5 to 0.9) | **−2.7**<br>(−6.4 to 1.8) |
| Alagoas | **0.9**<br>(0.3 to 1.6) | — | **−3.7**<br>(−8.9 to 3.5) | **−2.8**<br>(−7.9 to 4.3) |
| Bahia | **0.8**<br>(0.1 to 1.5) | — | **−3.9**<br>(−10.8 to 6.2) | **−3.1**<br>(−9.9 to 6.7) |
| Ceará | **0.9**<br>(0.3 to 1.6) | — | **−4.7**<br>(−9.8 to 1.8) | **−3.8**<br>(−8.8 to 2.6) |
| Maranhão | **1.5**<br>(0.6 to 2.5) | — | **−3.1**<br>(−12.4 to 11.7) | **−1.6**<br>(−10.8 to 13.0) |
| Paraíba | **0.8**<br>(0.3 to 1.4) | — | **−2.9**<br>(−8.6 to 5.4) | **−2.0**<br>(−7.9 to 6.3) |
| Pernambuco | **1.1**<br>(0.4 to 1.7) | — | **−4.8**<br>(−10.6 to 2.6) | **−3.7**<br>(−9.5 to 3.6) |
| Piauí | **0.863**<br>(−0.004 to 1.625) | — | **−3.6**<br>(−12.4 to 11.2) | **−2.7**<br>(−11.4 to 11.7) |
| Rio Grande do Norte | **1.0**<br>(0.4 to 1.6) | — | **−3.7**<br>(−9.1 to 3.7) | **−2.7**<br>(−8.1 to 4.6) |
| Sergipe | **1.1**<br>(0.5 to 1.7) | — | **−3.1**<br>(−8.3 to 3.9) | **−2.1**<br>(−7.3 to 5.0) |

#### **Supplementary Table S4.2** (continued)

Incidence rate: 2026–2035 – absolute scale.

| | Cases per 100,000 persons; positive = increase | | | |
|---|---|---|---|---|
| **Geographical area** | Age composition<br>(95% UI) | Geographic composition<br>(95% UI) | Age-specific rates<br>(95% UI) | Total change<br>(95% UI) |
| **Southeast** | **0.7**<br>(0.2 to 1.2) | **−0.1**<br>(−0.2 to −0.1) | **−1.8**<br>(−6.3 to 4.0) | **−1.2**<br>(−5.8 to 4.5) |
| Espírito Santo | **1.0**<br>(0.5 to 1.6) | — | **−3.1**<br>(−8.4 to 4.2) | **−2.2**<br>(−7.6 to 5.5) |
| Minas Gerais | **0.457**<br>(−0.004 to 0.913) | — | **−2.4**<br>(−8.4 to 7.5) | **−1.9**<br>(−8.0 to 7.9) |
| Rio de Janeiro | **1.3**<br>(0.3 to 2.3) | — | **0.7**<br>(−9.7 to 14.6) | **2.0**<br>(−8.5 to 15.9) |
| São Paulo | **0.5**<br>(0.1 to 1.1) | — | **−2.7**<br>(−8.4 to 5.2) | **−2.2**<br>(−7.9 to 5.8) |
| **South** | **0.6**<br>(0.2 to 1.0) | **−0.3**<br>(−0.5 to −0.2) | **−2.5**<br>(−6.0 to 1.9) | **−2.2**<br>(−5.7 to 2.2) |
| Paraná | **0.6**<br>(0.2 to 0.9) | — | **−2.1**<br>(−7.4 to 5.9) | **−1.6**<br>(−6.9 to 6.5) |
| Rio Grande do Sul | **0.6**<br>(0.1 to 1.2) | — | **−3.5**<br>(−9.2 to 4.2) | **−2.8**<br>(−8.6 to 4.9) |
| Santa Catarina | **0.40**<br>(0.04 to 0.78) | — | **−2.4**<br>(−5.5 to 1.8) | **−2.0**<br>(−5.2 to 2.3) |
| **Central-West** | **0.7**<br>(0.4 to 1.1) | **0.1**<br>(0.1 to 0.2) | **−2.6**<br>(−6.6 to 3.2) | **−1.7**<br>(−5.7 to 4.0) |
| Federal District | **0.58**<br>(0.01 to 1.09) | — | **−2.9**<br>(−8.0 to 6.1) | **−2.3**<br>(−7.3 to 6.4) |
| Goiás | **0.6**<br>(0.2 to 1.0) | — | **−2.1**<br>(−7.8 to 8.1) | **−1.5**<br>(−7.2 to 8.7) |
| Mato Grosso | **0.9**<br>(0.3 to 1.5) | — | **−3.7**<br>(−10.6 to 6.0) | **−2.8**<br>(−9.6 to 6.8) |
| Mato Grosso do Sul | **1.1**<br>(0.7 to 1.5) | — | **−3.5**<br>(−9.2 to 4.4) | **−2.4**<br>(−8.2 to 5.5) |

**Notes.** Components are accounting contributions, not causal effects (see Eq. S1.3). Geographic composition does not apply to individual federative units (—). Totals are summarized from paired posterior changes, not reconstructed from component medians. Absolute contributions are in cases per 100,000 persons. UI = 95% uncertainty interval.

### Supplementary Table S4.3

Number of deaths: 2015–2030 – relative scale.

| | % of initial level; positive = increase | | | | |
| --- | --- | --- | --- | --- | --- |
| **Geographical area** | Population size<br>(95% UI) | Age composition<br>(95% UI) | Geographic composition<br>(95% UI) | Age-specific rates<br>(95% UI) | Total change<br>(95% UI) |
| **Brazil** | **6.9**<br>(6.6 to 7.3) | **27.1**<br>(25.5 to 28.9) | **−0.7**<br>(−1.0 to −0.5) | **−5.0**<br>(−24.5 to 18.9) | **28.3**<br>(7.4 to 53.8) |
| **North** | **12.2**<br>(11.4 to 13.0) | **38.9**<br>(36.2 to 42.2) | **1.0**<br>(0.6 to 1.4) | **1.9**<br>(−22.9 to 33.1) | **54.0**<br>(26.4 to 88.6) |
| Acre | **11.0**<br>(10.5 to 11.5) | **38.8**<br>(35.3 to 43.1) | — | **−10.9**<br>(−40.1 to 28.1) | **38.8**<br>(6.3 to 81.9) |
| Amapá | **9.6**<br>(9.0 to 10.3) | **41.2**<br>(37.3 to 46.0) | — | **8.3**<br>(−23.3 to 49.5) | **59.1**<br>(24.0 to 104.7) |
| Amazonas | **17.2**<br>(15.9 to 18.7) | **40.0**<br>(36.1 to 44.8) | — | **7.7**<br>(−25.1 to 50.8) | **64.8**<br>(28.0 to 113.2) |
| Pará | **8.7**<br>(8.0 to 9.5) | **39.6**<br>(36.0 to 44.0) | — | **−2.7**<br>(−35.2 to 41.7) | **45.5**<br>(9.6 to 94.4) |
| Rondônia | **3.1**<br>(2.6 to 3.7) | **40.2**<br>(36.2 to 45.4) | — | **−3.8**<br>(−37.8 to 44.6) | **39.4**<br>(1.8 to 92.5) |
| Roraima | **71.2**<br>(64.9 to 79.3) | **36.9**<br>(32.4 to 43.0) | — | **17.2**<br>(−31.7 to 86.6) | **125.4**<br>(67.4 to 206.6) |
| Tocantins | **11.0**<br>(10.2 to 12.0) | **36.6**<br>(33.0 to 41.2) | — | **10.4**<br>(−26.8 to 62.4) | **57.9**<br>(17.0 to 114.8) |
| **Northeast** | **2.8**<br>(2.7 to 3.0) | **28.5**<br>(26.9 to 30.3) | **−0.10**<br>(−0.21 to 0.02) | **−13.7**<br>(−31.5 to 8.2) | **17.6**<br>(−1.6 to 41.0) |
| Alagoas | **−0.8**<br>(−0.9 to −0.8) | **29.9**<br>(27.7 to 32.7) | — | **−21.0**<br>(−43.5 to 9.4) | **8.2**<br>(−16.0 to 40.6) |
| Bahia | **1.0**<br>(0.9 to 1.1) | **28.9**<br>(26.8 to 31.4) | — | **−18.8**<br>(−42.2 to 12.3) | **11.0**<br>(−14.0 to 44.0) |
| Ceará | **4.9**<br>(4.5 to 5.3) | **28.6**<br>(26.2 to 31.6) | — | **−10.6**<br>(−37.6 to 25.9) | **22.9**<br>(−6.4 to 62.3) |
| Maranhão | **1.6**<br>(1.6 to 1.7) | **32.6**<br>(29.6 to 36.4) | — | **−6.8**<br>(−39.2 to 39.6) | **27.4**<br>(−7.5 to 77.0) |
| Paraíba | **6.7**<br>(6.2 to 7.3) | **25.0**<br>(22.8 to 27.8) | — | **−7.2**<br>(−37.2 to 34.1) | **24.6**<br>(−7.7 to 68.7) |
| Pernambuco | **2.7**<br>(2.5 to 2.9) | **24.4**<br>(22.4 to 26.9) | — | **−20.1**<br>(−45.2 to 14.9) | **6.9**<br>(−19.9 to 44.1) |
| Piauí | **4.3**<br>(4.0 to 4.6) | **34.0**<br>(31.0 to 37.7) | — | **−0.7**<br>(−33.7 to 45.0) | **37.5**<br>(1.9 to 86.4) |
| Rio Grande do Norte | **3.9**<br>(3.7 to 4.2) | **30.1**<br>(27.5 to 33.4) | — | **−10.0**<br>(−38.5 to 29.0) | **24.1**<br>(−6.7 to 65.8) |
| Sergipe | **6.6**<br>(6.2 to 7.2) | **32.4**<br>(29.3 to 36.5) | — | **−12.5**<br>(−45.0 to 34.7) | **26.6**<br>(−8.8 to 77.5) |

### **Supplementary Table S4.3** (continued)

Number of deaths: 2015–2030 – relative scale.

| | % of initial level; positive = increase | | | | |
|---|---|---|---|---|---|
| **Geographical area** | Population size<br>(95% UI) | Age composition<br>(95% UI) | Geographic composition<br>(95% UI) | Age-specific rates<br>(95% UI) | Total change<br>(95% UI) |
| **Southeast** | **5.0**<br>(4.7 to 5.2) | **24.5**<br>(22.8 to 26.6) | **−1.4**<br>(−1.7 to −1.1) | **−2.0**<br>(−26.7 to 30.3) | **26.1**<br>(0.1 to 60.0) |
| Espírito Santo | **12.3**<br>(11.2 to 13.7) | **33.4**<br>(29.8 to 38.3) | — | **2.2**<br>(−39.4 to 64.2) | **48.0**<br>(2.8 to 114.7) |
| Minas Gerais | **5.6**<br>(5.1 to 6.1) | **29.6**<br>(27.0 to 32.8) | — | **−7.9**<br>(−40.3 to 38.1) | **27.3**<br>(−7.5 to 76.3) |
| Rio de Janeiro | **−1.0**<br>(−1.1 to −1.0) | **19.7**<br>(17.9 to 22.1) | — | **−16.7**<br>(−42.9 to 19.7) | **2.0**<br>(−25.5 to 40.0) |
| São Paulo | **6.9**<br>(6.5 to 7.3) | **25.2**<br>(23.0 to 27.9) | — | **10.6**<br>(−25.9 to 62.5) | **42.7**<br>(4.4 to 96.6) |
| **South** | **12.1**<br>(11.4 to 12.9) | **27.1**<br>(25.2 to 29.4) | **−3.5**<br>(−4.4 to −2.7) | **1.2**<br>(−25.7 to 36.4) | **36.9**<br>(8.2 to 74.2) |
| Paraná | **12.0**<br>(11.2 to 13.1) | **29.4**<br>(26.4 to 33.4) | — | **−0.2**<br>(−38.5 to 55.8) | **41.2**<br>(−0.1 to 101.2) |
| Rio Grande do Sul | **0.7**<br>(0.7 to 0.8) | **24.5**<br>(22.5 to 26.9) | — | **−0.4**<br>(−31.0 to 41.4) | **24.8**<br>(−7.0 to 68.3) |
| Santa Catarina | **32.2**<br>(29.4 to 35.8) | **31.8**<br>(28.9 to 35.5) | — | **5.1**<br>(−37.7 to 66.7) | **69.1**<br>(21.6 to 136.5) |
| **Central-West** | **19.5**<br>(18.3 to 20.8) | **32.6**<br>(30.2 to 35.6) | **0.1**<br>(−0.5 to 0.6) | **−0.9**<br>(−28.5 to 34.9) | **51.2**<br>(20.7 to 90.8) |
| Federal District | **9.1**<br>(8.5 to 9.8) | **41.9**<br>(38.3 to 46.5) | — | **−19.7**<br>(−49.2 to 21.0) | **31.4**<br>(−1.4 to 76.1) |
| Goiás | **20.4**<br>(19.0 to 22.1) | **30.0**<br>(27.2 to 33.7) | — | **−9.2**<br>(−42.3 to 36.9) | **41.3**<br>(4.7 to 91.6) |
| Mato Grosso | **27.5**<br>(25.0 to 30.7) | **31.8**<br>(28.4 to 36.1) | — | **−1.9**<br>(−40.5 to 53.5) | **57.4**<br>(14.1 to 119.2) |
| Mato Grosso do Sul | **15.8**<br>(14.4 to 17.5) | **28.9**<br>(25.9 to 33.0) | — | **13.3**<br>(−30.0 to 76.8) | **58.0**<br>(11.1 to 126.2) |

**Notes.** Components are accounting contributions, not causal effects (see Eq. S1.3). Geographic composition does not apply to individual federative units (—). Totals are summarized from paired posterior changes, not reconstructed from component medians. Relative contributions are expressed as percentages of the modeled initial level of each window. UI = 95% uncertainty interval.

### Supplementary Table S4.3

Number of deaths: 2015–2030 – absolute scale.

| | Deaths (number); positive = increase | | | | |
| --- | --- | --- | --- | --- | --- |
| **Geographical area** | Population size<br>(95% UI) | Age composition<br>(95% UI) | Geographic composition<br>(95% UI) | Age-specific rates<br>(95% UI) | Total change<br>(95% UI) |
| **Brazil** | **391**<br>(359 to 426) | **1,533**<br>(1,390 to 1,688) | **−41**<br>(−56 to −25) | **−282**<br>(−1,390 to 1,071) | **1,598**<br>(418 to 3,056) |
| **North** | **64**<br>(57 to 72) | **205**<br>(180 to 233) | **5**<br>(3 to 7) | **10**<br>(−121 to 175) | **284**<br>(139 to 471) |
| Acre | **3**<br>(3 to 3) | **10**<br>(9 to 13) | — | **−3**<br>(−11 to 8) | **10**<br>(2 to 23) |
| Amapá | **1**<br>(1 to 2) | **6**<br>(5 to 7) | — | **1**<br>(−3 to 7) | **9**<br>(4 to 16) |
| Amazonas | **28**<br>(23 to 32) | **64**<br>(54 to 77) | — | **12**<br>(−40 to 82) | **104**<br>(45 to 185) |
| Pará | **22**<br>(19 to 26) | **101**<br>(86 to 119) | — | **−7**<br>(−91 to 107) | **116**<br>(24 to 243) |
| Rondônia | **1**<br>(1 to 1) | **15**<br>(12 to 18) | — | **−1**<br>(−14 to 17) | **15**<br>(1 to 35) |
| Roraima | **8**<br>(7 to 10) | **4**<br>(3 to 5) | — | **2**<br>(−4 to 10) | **14**<br>(7 to 24) |
| Tocantins | **2**<br>(2 to 3) | **7**<br>(6 to 9) | — | **2**<br>(−6 to 13) | **12**<br>(3 to 24) |
| **Northeast** | **55**<br>(50 to 61) | **555**<br>(499 to 616) | **−2**<br>(−4 to 0) | **−266**<br>(−617 to 160) | **341**<br>(−31 to 802) |
| Alagoas | **−1**<br>(−1 to −1) | **29**<br>(24 to 34) | — | **−20**<br>(−43 to 9) | **8**<br>(−16 to 39) |
| Bahia | **5**<br>(4 to 6) | **149**<br>(128 to 171) | — | **−97**<br>(−220 to 63) | **57**<br>(−72 to 228) |
| Ceará | **14**<br>(12 to 16) | **84**<br>(72 to 98) | — | **−31**<br>(−111 to 76) | **67**<br>(−19 to 184) |
| Maranhão | **4**<br>(4 to 5) | **82**<br>(69 to 98) | — | **−17**<br>(−99 to 100) | **69**<br>(−19 to 195) |
| Paraíba | **6**<br>(5 to 8) | **24**<br>(20 to 29) | — | **−7**<br>(−36 to 33) | **24**<br>(−7 to 67) |
| Pernambuco | **12**<br>(11 to 14) | **111**<br>(96 to 129) | — | **−91**<br>(−209 to 68) | **32**<br>(−91 to 203) |
| Piauí | **4**<br>(3 to 5) | **31**<br>(26 to 37) | — | **−1**<br>(−31 to 41) | **34**<br>(2 to 80) |
| Rio Grande do Norte | **4**<br>(3 to 4) | **28**<br>(23 to 34) | — | **−9**<br>(−36 to 27) | **22**<br>(−6 to 62) |
| Sergipe | **4**<br>(3 to 4) | **17**<br>(14 to 21) | — | **−7**<br>(−24 to 18) | **14**<br>(−5 to 42) |

### Supplementary Table S4.3 (continued)

Number of deaths: 2015–2030 – absolute scale.

| | Deaths (number); positive = increase | | | | |
|---|---|---|---|---|---|
| **Geographical area** | Population size<br>(95% UI) | Age composition<br>(95% UI) | Geographic composition<br>(95% UI) | Age-specific rates<br>(95% UI) | Total change<br>(95% UI) |
| **Southeast** | **118**<br>(108 to 129) | **582**<br>(523 to 650) | **−34**<br>(−41 to −27) | **−46**<br>(−635 to 721) | **619**<br>(3 to 1,429) |
| Espírito Santo | **11**<br>(9 to 13) | **29**<br>(24 to 35) | — | **2**<br>(−35 to 56) | **42**<br>(2 to 101) |
| Minas Gerais | **20**<br>(17 to 23) | **106**<br>(91 to 123) | — | **−28**<br>(−145 to 136) | **98**<br>(−27 to 275) |
| Rio de Janeiro | **−9**<br>(−10 to −8) | **175**<br>(151 to 203) | — | **−148**<br>(−383 to 174) | **17**<br>(−226 to 356) |
| São Paulo | **72**<br>(64 to 80) | **262**<br>(229 to 302) | — | **110**<br>(−270 to 653) | **444**<br>(46 to 1,013) |
| **South** | **66**<br>(59 to 74) | **148**<br>(131 to 168) | **−19**<br>(−25 to −14) | **7**<br>(−141 to 200) | **202**<br>(45 to 408) |
| Paraná | **21**<br>(18 to 24) | **51**<br>(43 to 61) | — | **0**<br>(−68 to 98) | **72**<br>(0 to 178) |
| Rio Grande do Sul | **2**<br>(2 to 2) | **73**<br>(63 to 84) | — | **−1**<br>(−93 to 123) | **74**<br>(−21 to 204) |
| Santa Catarina | **24**<br>(20 to 28) | **24**<br>(20 to 28) | — | **4**<br>(−28 to 49) | **51**<br>(16 to 102) |
| **Central-West** | **51**<br>(46 to 58) | **86**<br>(75 to 98) | **0**<br>(−1 to 2) | **−2**<br>(−75 to 92) | **135**<br>(54 to 241) |
| Federal District | **2**<br>(2 to 2) | **10**<br>(8 to 12) | — | **−5**<br>(−12 to 5) | **7**<br>(0 to 18) |
| Goiás | **17**<br>(15 to 20) | **25**<br>(21 to 30) | — | **−8**<br>(−36 to 31) | **35**<br>(4 to 78) |
| Mato Grosso | **25**<br>(21 to 29) | **29**<br>(24 to 35) | — | **−2**<br>(−37 to 48) | **51**<br>(12 to 108) |
| Mato Grosso do Sul | **10**<br>(9 to 12) | **19**<br>(16 to 23) | — | **9**<br>(−20 to 51) | **38**<br>(7 to 84) |

**Notes.** Components are accounting contributions, not causal effects (see Eq. S1.3). Geographic composition does not apply to individual federative units (—). Totals are summarized from paired posterior changes, not reconstructed from component medians. Absolute contributions are in numbers of deaths. UI = 95% uncertainty interval.

### Supplementary Table S4.3

Number of deaths: 2026–2030 – relative scale.

| | % of initial level; positive = increase | | | | |
|---|---|---|---|---|---|
| **Geographical area** | Population size<br>(95% UI) | Age composition<br>(95% UI) | Geographic composition<br>(95% UI) | Age-specific rates<br>(95% UI) | Total change<br>(95% UI) |
| **Brazil** | **1.3**<br>(1.3 to 1.4) | **5.8**<br>(5.2 to 6.5) | **0.003**<br>(−0.117 to 0.120) | **−7.3**<br>(−18.1 to 5.1) | **−0.1**<br>(−11.3 to 12.7) |
| **North** | **2.6**<br>(2.4 to 2.8) | **8.3**<br>(7.3 to 9.3) | **0.3**<br>(0.2 to 0.5) | **−6.0**<br>(−18.8 to 9.0) | **5.3**<br>(−8.3 to 21.1) |
| Acre | **1.3**<br>(1.1 to 1.4) | **8.9**<br>(7.7 to 10.3) | — | **−8.9**<br>(−25.7 to 11.8) | **1.2**<br>(−16.6 to 23.1) |
| Amapá | **1.6**<br>(1.4 to 1.8) | **8.8**<br>(7.5 to 10.3) | — | **−6.2**<br>(−22.3 to 13.4) | **4.2**<br>(−13.0 to 25.0) |
| Amazonas | **3.6**<br>(3.3 to 4.0) | **8.5**<br>(7.2 to 10.2) | — | **−5.0**<br>(−21.7 to 15.5) | **7.2**<br>(−10.7 to 29.2) |
| Pará | **1.9**<br>(1.7 to 2.2) | **8.6**<br>(7.3 to 10.1) | — | **−6.5**<br>(−24.8 to 16.3) | **4.0**<br>(−15.3 to 28.2) |
| Rondônia | **1.2**<br>(1.1 to 1.4) | **8.3**<br>(6.8 to 10.0) | — | **−9.0**<br>(−28.2 to 15.6) | **0.5**<br>(−19.8 to 26.5) |
| Roraima | **11.9**<br>(10.6 to 13.4) | **7.0**<br>(5.8 to 8.5) | — | **−7.7**<br>(−27.1 to 17.1) | **11.2**<br>(−10.1 to 38.4) |
| Tocantins | **2.0**<br>(1.8 to 2.2) | **7.4**<br>(6.2 to 8.8) | — | **−5.0**<br>(−23.9 to 18.7) | **4.3**<br>(−15.6 to 29.4) |
| **Northeast** | **0.6**<br>(0.6 to 0.7) | **6.7**<br>(6.1 to 7.4) | **−0.01**<br>(−0.08 to 0.05) | **−7.6**<br>(−18.6 to 5.0) | **−0.2**<br>(−11.6 to 12.9) |
| Alagoas | **−0.2**<br>(−0.2 to −0.2) | **7.2**<br>(6.2 to 8.3) | — | **−10.5**<br>(−25.9 to 8.8) | **−3.5**<br>(−19.6 to 16.5) |
| Bahia | **0.4**<br>(0.3 to 0.4) | **6.5**<br>(5.5 to 7.6) | — | **−8.6**<br>(−24.7 to 10.9) | **−1.8**<br>(−18.5 to 18.5) |
| Ceará | **1.2**<br>(1.1 to 1.4) | **7.0**<br>(5.9 to 8.1) | — | **−6.2**<br>(−23.7 to 15.4) | **2.0**<br>(−16.3 to 24.5) |
| Maranhão | **−0.01**<br>(−0.01 to −0.01) | **7.7**<br>(6.7 to 9.0) | — | **−9.5**<br>(−29.0 to 15.4) | **−1.8**<br>(−22.1 to 24.1) |
| Paraíba | **1.5**<br>(1.3 to 1.7) | **5.7**<br>(4.9 to 6.7) | — | **−8.3**<br>(−27.0 to 15.3) | **−1.1**<br>(−20.5 to 23.4) |
| Pernambuco | **0.7**<br>(0.6 to 0.8) | **6.2**<br>(5.2 to 7.3) | — | **−7.7**<br>(−25.9 to 15.3) | **−0.7**<br>(−19.7 to 23.0) |
| Piauí | **0.7**<br>(0.6 to 0.8) | **6.9**<br>(5.8 to 8.1) | — | **−7.1**<br>(−25.7 to 16.4) | **0.4**<br>(−19.0 to 24.9) |
| Rio Grande do Norte | **0.8**<br>(0.7 to 0.9) | **7.1**<br>(6.0 to 8.4) | — | **−6.0**<br>(−24.3 to 16.7) | **1.9**<br>(−17.2 to 25.6) |
| Sergipe | **1.2**<br>(1.0 to 1.3) | **7.6**<br>(6.3 to 9.0) | — | **−6.6**<br>(−27.1 to 20.2) | **2.1**<br>(−19.4 to 30.1) |

### **Supplementary Table S4.3** (continued)

Number of deaths: 2026–2030 – relative scale.

| | % of initial level; positive = increase | | | | |
| --- | --- | --- | --- | --- | --- |
| **Geographical area** | Population size<br>(95% UI) | Age composition<br>(95% UI) | Geographic composition<br>(95% UI) | Age-specific rates<br>(95% UI) | Total change<br>(95% UI) |
| **Southeast** | **0.8**<br>(0.7 to 0.9) | **5.0**<br>(4.2 to 5.8) | **−0.2**<br>(−0.3 to −0.1) | **−7.6**<br>(−21.9 to 9.6) | **−2.0**<br>(−16.6 to 15.7) |
| Espírito Santo | **2.2**<br>(1.9 to 2.5) | **6.2**<br>(4.8 to 7.9) | — | **−7.6**<br>(−30.2 to 22.6) | **0.8**<br>(−22.8 to 32.2) |
| Minas Gerais | **1.1**<br>(1.0 to 1.3) | **6.2**<br>(5.1 to 7.4) | — | **−8.7**<br>(−28.2 to 16.6) | **−1.3**<br>(−21.7 to 24.7) |
| Rio de Janeiro | **0.1**<br>(0.1 to 0.1) | **4.6**<br>(3.6 to 5.8) | — | **−8.2**<br>(−27.2 to 15.9) | **−3.4**<br>(−23.0 to 21.2) |
| São Paulo | **0.8**<br>(0.7 to 0.9) | **4.6**<br>(3.6 to 5.6) | — | **−7.6**<br>(−26.8 to 16.9) | **−2.3**<br>(−21.9 to 22.8) |
| **South** | **2.1**<br>(1.9 to 2.3) | **5.5**<br>(4.8 to 6.3) | **−0.7**<br>(−1.0 to −0.4) | **−7.5**<br>(−22.3 to 10.2) | **−0.6**<br>(−15.8 to 17.7) |
| Paraná | **1.8**<br>(1.6 to 2.1) | **6.0**<br>(4.9 to 7.4) | — | **−8.7**<br>(−30.0 to 19.2) | **−0.9**<br>(−23.0 to 28.0) |
| Rio Grande do Sul | **−0.1**<br>(−0.2 to −0.1) | **5.0**<br>(4.2 to 6.0) | — | **−7.2**<br>(−25.8 to 15.9) | **−2.3**<br>(−21.3 to 21.2) |
| Santa Catarina | **5.7**<br>(5.0 to 6.5) | **5.7**<br>(4.8 to 6.8) | — | **−8.2**<br>(−29.0 to 18.6) | **3.2**<br>(−18.8 to 31.5) |
| **Central-West** | **3.6**<br>(3.3 to 3.9) | **6.7**<br>(5.9 to 7.6) | **0.1**<br>(−0.1 to 0.3) | **−7.5**<br>(−21.5 to 9.5) | **2.9**<br>(−12.0 to 20.8) |
| Federal District | **1.6**<br>(1.4 to 1.8) | **9.0**<br>(7.6 to 10.6) | — | **−11.8**<br>(−29.3 to 10.0) | **−1.3**<br>(−19.7 to 21.7) |
| Goiás | **3.6**<br>(3.2 to 4.1) | **6.5**<br>(5.4 to 7.8) | — | **−8.3**<br>(−26.9 to 15.5) | **1.8**<br>(−17.8 to 26.8) |
| Mato Grosso | **5.6**<br>(5.0 to 6.5) | **6.3**<br>(5.2 to 7.7) | — | **−7.5**<br>(−27.8 to 18.9) | **4.5**<br>(−17.2 to 32.5) |
| Mato Grosso do Sul | **2.7**<br>(2.4 to 3.1) | **5.6**<br>(4.6 to 6.8) | — | **−6.8**<br>(−28.7 to 22.0) | **1.5**<br>(−21.4 to 31.6) |

**Notes.** Components are accounting contributions, not causal effects (see Eq. S1.3). Geographic composition does not apply to individual federative units (—). Totals are summarized from paired posterior changes, not reconstructed from component medians. Relative contributions are expressed as percentages of the modeled initial level of each window. UI = 95% uncertainty interval.

#### Supplementary Table S4.3

Number of deaths: 2026–2030 – absolute scale.

| | Deaths (number); positive = increase | | | | |
| --- | --- | --- | --- | --- | --- |
| **Geographical area** | Population size<br>(95% UI) | Age composition<br>(95% UI) | Geographic composition<br>(95% UI) | Age-specific rates<br>(95% UI) | Total change<br>(95% UI) |
| **Brazil** | **98**<br>(83 to 114) | **422**<br>(352 to 507) | **0**<br>(−9 to 9) | **−527**<br>(−1,304 to 382) | **−7**<br>(−812 to 950) |
| **North** | **20**<br>(17 to 24) | **64**<br>(51 to 79) | **2**<br>(1 to 4) | **−46**<br>(−144 to 71) | **40**<br>(−64 to 168) |
| Acre | **0**<br>(0 to 1) | **3**<br>(2 to 4) | — | **−3**<br>(−10 to 4) | **0**<br>(−6 to 9) |
| Amapá | **0**<br>(0 to 0) | **2**<br>(1 to 3) | — | **−1**<br>(−5 to 3) | **1**<br>(−3 to 6) |
| Amazonas | **9**<br>(7 to 11) | **21**<br>(16 to 28) | — | **−12**<br>(−54 to 39) | **18**<br>(−26 to 75) |
| Pará | **7**<br>(5 to 9) | **31**<br>(23 to 41) | — | **−23**<br>(−90 to 60) | **14**<br>(−55 to 105) |
| Rondônia | **1**<br>(0 to 1) | **4**<br>(3 to 6) | — | **−5**<br>(−15 to 8) | **0**<br>(−10 to 14) |
| Roraima | **3**<br>(2 to 4) | **2**<br>(1 to 2) | — | **−2**<br>(−6 to 4) | **3**<br>(−2 to 9) |
| Tocantins | **1**<br>(0 to 1) | **2**<br>(2 to 3) | — | **−2**<br>(−7 to 6) | **1**<br>(−5 to 10) |
| **Northeast** | **15**<br>(13 to 18) | **155**<br>(129 to 186) | **0**<br>(−2 to 1) | **−173**<br>(−425 to 117) | **−4**<br>(−264 to 302) |
| Alagoas | **0**<br>(0 to 0) | **8**<br>(6 to 10) | — | **−11**<br>(−28 to 10) | **−4**<br>(−21 to 18) |
| Bahia | **2**<br>(2 to 3) | **38**<br>(29 to 49) | — | **−50**<br>(−145 to 65) | **−10**<br>(−107 to 111) |
| Ceará | **4**<br>(3 to 6) | **25**<br>(19 to 32) | — | **−22**<br>(−84 to 56) | **7**<br>(−57 to 90) |
| Maranhão | **0**<br>(0 to 0) | **25**<br>(19 to 34) | — | **−31**<br>(−95 to 52) | **−6**<br>(−71 to 82) |
| Paraíba | **2**<br>(1 to 2) | **7**<br>(5 to 9) | — | **−10**<br>(−33 to 19) | **−1**<br>(−25 to 29) |
| Pernambuco | **4**<br>(3 to 5) | **30**<br>(23 to 41) | — | **−37**<br>(−129 to 78) | **−4**<br>(−97 to 118) |
| Piauí | **1**<br>(1 to 1) | **9**<br>(6 to 12) | — | **−9**<br>(−33 to 21) | **1**<br>(−24 to 33) |
| Rio Grande do Norte | **1**<br>(1 to 1) | **8**<br>(6 to 11) | — | **−7**<br>(−28 to 19) | **2**<br>(−19 to 30) |
| Sergipe | **1**<br>(1 to 1) | **5**<br>(4 to 7) | — | **−4**<br>(−18 to 14) | **1**<br>(−13 to 21) |

#### **Supplementary Table S4.3** (continued)

Number of deaths: 2026–2030 – absolute scale.

| | Deaths (number); positive = increase | | | | |
| --- | --- | --- | --- | --- | --- |
| **Geographical area** | Population size<br>(95% UI) | Age composition<br>(95% UI) | Geographic composition<br>(95% UI) | Age-specific rates<br>(95% UI) | Total change<br>(95% UI) |
| **Southeast** | **25**<br>(20 to 30) | **152**<br>(120 to 191) | **−5**<br>(−9 to −3) | **−231**<br>(−663 to 300) | **−61**<br>(−502 to 493) |
| Espírito Santo | **3**<br>(2 to 4) | **8**<br>(5 to 12) | — | **−10**<br>(−39 to 30) | **1**<br>(−29 to 43) |
| Minas Gerais | **5**<br>(4 to 7) | **29**<br>(21 to 39) | — | **−40**<br>(−132 to 79) | **−6**<br>(−100 to 118) |
| Rio de Janeiro | **1**<br>(1 to 1) | **43**<br>(31 to 61) | — | **−76**<br>(−257 to 153) | **−32**<br>(−216 to 206) |
| São Paulo | **12**<br>(9 to 16) | **69**<br>(51 to 94) | — | **−116**<br>(−407 to 268) | **−34**<br>(−331 to 364) |
| **South** | **16**<br>(13 to 20) | **41**<br>(33 to 52) | **−5**<br>(−8 to −3) | **−56**<br>(−168 to 79) | **−4**<br>(−119 to 137) |
| Paraná | **4**<br>(3 to 6) | **15**<br>(11 to 21) | — | **−21**<br>(−76 to 50) | **−2**<br>(−58 to 73) |
| Rio Grande do Sul | **−1**<br>(−1 to 0) | **19**<br>(14 to 25) | — | **−27**<br>(−99 to 62) | **−9**<br>(−81 to 83) |
| Santa Catarina | **7**<br>(5 to 9) | **7**<br>(5 to 9) | — | **−10**<br>(−36 to 23) | **4**<br>(−23 to 40) |
| **Central-West** | **14**<br>(11 to 17) | **26**<br>(20 to 33) | **0**<br>(0 to 1) | **−29**<br>(−84 to 38) | **11**<br>(−46 to 83) |
| Federal District | **0**<br>(0 to 1) | **3**<br>(2 to 4) | — | **−4**<br>(−9 to 3) | **0**<br>(−6 to 7) |
| Goiás | **4**<br>(3 to 6) | **8**<br>(6 to 10) | — | **−10**<br>(−32 to 19) | **2**<br>(−21 to 33) |
| Mato Grosso | **8**<br>(6 to 10) | **9**<br>(6 to 12) | — | **−10**<br>(−38 to 27) | **6**<br>(−23 to 46) |
| Mato Grosso do Sul | **3**<br>(2 to 4) | **6**<br>(4 to 8) | — | **−7**<br>(−30 to 24) | **2**<br>(−22 to 34) |

**Notes.** Components are accounting contributions, not causal effects (see Eq. S1.3). Geographic composition does not apply to individual federative units (—). Totals are summarized from paired posterior changes, not reconstructed from component medians. Absolute contributions are in numbers of deaths. UI = 95% uncertainty interval.

### Supplementary Table S4.3

Number of deaths: 2026–2035 – relative scale.

| | % of initial level; positive = increase | | | | |
| --- | --- | --- | --- | --- | --- |
| **Geographical area** | Population size<br>(95% UI) | Age composition<br>(95% UI) | Geographic composition<br>(95% UI) | Age-specific rates<br>(95% UI) | Total change<br>(95% UI) |
| **Brazil** | **2.5**<br>(2.3 to 2.8) | **12.6**<br>(10.8 to 14.7) | **0.1**<br>(−0.2 to 0.4) | **−16.1**<br>(−33.0 to 5.1) | **−0.8**<br>(−19.0 to 21.9) |
| **North** | **5.4**<br>(4.8 to 6.1) | **19.0**<br>(15.9 to 22.7) | **0.7**<br>(0.3 to 1.1) | **−13.6**<br>(−33.6 to 13.1) | **11.4**<br>(−11.2 to 41.7) |
| Acre | **2.4**<br>(2.0 to 2.8) | **19.7**<br>(15.9 to 24.7) | — | **−20.1**<br>(−44.0 to 13.8) | **2.1**<br>(−25.2 to 40.2) |
| Amapá | **3.2**<br>(2.8 to 3.8) | **20.2**<br>(16.0 to 25.8) | — | **−14.1**<br>(−38.5 to 19.5) | **9.4**<br>(−18.4 to 47.6) |
| Amazonas | **7.6**<br>(6.5 to 9.0) | **20.0**<br>(15.5 to 26.0) | — | **−11.6**<br>(−37.3 to 24.9) | **16.0**<br>(−13.7 to 58.3) |
| Pará | **4.0**<br>(3.3 to 4.8) | **19.4**<br>(15.4 to 24.7) | — | **−14.8**<br>(−41.7 to 23.9) | **8.7**<br>(−21.8 to 52.0) |
| Rondônia | **2.3**<br>(1.9 to 2.8) | **18.2**<br>(13.9 to 24.1) | — | **−20.4**<br>(−47.6 to 20.8) | **0.2**<br>(−30.7 to 46.3) |
| Roraima | **24.6**<br>(20.5 to 30.0) | **17.6**<br>(13.4 to 23.8) | — | **−18.4**<br>(−48.6 to 27.4) | **23.9**<br>(−13.0 to 79.0) |
| Tocantins | **4.0**<br>(3.4 to 4.9) | **16.5**<br>(12.6 to 21.7) | — | **−11.3**<br>(−40.9 to 32.4) | **9.2**<br>(−23.9 to 57.9) |
| **Northeast** | **1.2**<br>(1.0 to 1.3) | **14.6**<br>(12.6 to 16.9) | **−0.001**<br>(−0.163 to 0.171) | **−16.7**<br>(−33.7 to 4.5) | **−0.9**<br>(−19.4 to 22.1) |
| Alagoas | **−0.7**<br>(−0.9 to −0.6) | **15.2**<br>(12.4 to 18.8) | — | **−22.9**<br>(−44.3 to 7.2) | **−8.4**<br>(−31.7 to 24.1) |
| Bahia | **0.6**<br>(0.6 to 0.8) | **14.0**<br>(11.1 to 17.7) | — | **−19.1**<br>(−41.8 to 12.3) | **−4.3**<br>(−28.9 to 29.5) |
| Ceará | **2.4**<br>(2.1 to 2.9) | **15.4**<br>(12.3 to 19.5) | — | **−14.0**<br>(−39.8 to 22.8) | **3.8**<br>(−24.5 to 44.0) |
| Maranhão | **−0.1**<br>(−0.2 to −0.1) | **16.6**<br>(13.3 to 21.1) | — | **−21.0**<br>(−48.4 to 20.1) | **−4.5**<br>(−34.5 to 40.1) |
| Paraíba | **2.8**<br>(2.3 to 3.3) | **12.2**<br>(9.7 to 15.5) | — | **−18.3**<br>(−44.8 to 19.7) | **−3.3**<br>(−32.0 to 37.7) |
| Pernambuco | **1.3**<br>(1.1 to 1.6) | **13.2**<br>(10.4 to 16.9) | — | **−16.9**<br>(−42.8 to 20.3) | **−2.4**<br>(−30.4 to 37.5) |
| Piauí | **1.1**<br>(0.9 to 1.3) | **14.9**<br>(11.7 to 19.3) | — | **−16.0**<br>(−43.0 to 23.6) | **0.02**<br>(−29.52 to 43.07) |
| Rio Grande do Norte | **1.5**<br>(1.2 to 1.7) | **15.2**<br>(11.9 to 19.4) | — | **−13.5**<br>(−40.1 to 24.8) | **3.2**<br>(−25.8 to 44.6) |
| Sergipe | **2.2**<br>(1.8 to 2.7) | **16.5**<br>(12.7 to 21.7) | — | **−15.0**<br>(−45.0 to 31.3) | **3.7**<br>(−29.4 to 54.2) |

#### **Supplementary Table S4.3** (continued)

Number of deaths: 2026–2035 – relative scale.

| | % of initial level; positive = increase | | | | |
|---|---|---|---|---|---|
| **Geographical area** | Population size<br>(95% UI) | Age composition<br>(95% UI) | Geographic composition<br>(95% UI) | Age-specific rates<br>(95% UI) | Total change<br>(95% UI) |
| **Southeast** | **1.4**<br>(1.2 to 1.6) | **10.6**<br>(8.5 to 13.3) | **−0.3**<br>(−0.6 to −0.1) | **−16.7**<br>(−37.8 to 11.9) | **−5.1**<br>(−27.4 to 25.2) |
| Espírito Santo | **4.3**<br>(3.5 to 5.5) | **13.4**<br>(9.6 to 18.8) | — | **−17.0**<br>(−48.5 to 33.3) | **0.8**<br>(−33.8 to 55.3) |
| Minas Gerais | **2.0**<br>(1.7 to 2.4) | **13.1**<br>(10.1 to 17.2) | — | **−19.1**<br>(−46.4 to 22.1) | **−4.0**<br>(−33.5 to 40.3) |
| Rio de Janeiro | **−0.05**<br>(−0.11 to −0.02) | **10.1**<br>(7.3 to 14.0) | — | **−17.9**<br>(−44.4 to 21.5) | **−7.8**<br>(−36.1 to 33.8) |
| São Paulo | **1.4**<br>(1.2 to 1.6) | **9.6**<br>(7.1 to 13.0) | — | **−17.0**<br>(−44.0 to 23.5) | **−5.9**<br>(−34.6 to 36.6) |
| **South** | **4.0**<br>(3.5 to 4.7) | **11.9**<br>(9.9 to 14.3) | **−1.5**<br>(−2.4 to −0.7) | **−16.7**<br>(−38.4 to 12.3) | **−2.3**<br>(−25.5 to 28.6) |
| Paraná | **3.3**<br>(2.7 to 4.1) | **12.9**<br>(9.8 to 17.2) | — | **−19.3**<br>(−48.7 to 26.2) | **−3.0**<br>(−35.0 to 46.0) |
| Rio Grande do Sul | **−0.9**<br>(−1.1 to −0.7) | **10.7**<br>(8.4 to 13.6) | — | **−15.9**<br>(−41.8 to 20.7) | **−6.1**<br>(−33.2 to 32.0) |
| Santa Catarina | **11.7**<br>(9.6 to 14.6) | **12.9**<br>(10.2 to 16.6) | — | **−18.7**<br>(−48.4 to 26.7) | **6.0**<br>(−27.5 to 56.5) |
| **Central-West** | **7.5**<br>(6.5 to 8.6) | **14.8**<br>(12.2 to 18.0) | **0.3**<br>(−0.2 to 0.9) | **−16.9**<br>(−38.4 to 12.2) | **5.7**<br>(−18.5 to 38.2) |
| Federal District | **3.0**<br>(2.6 to 3.6) | **19.1**<br>(15.0 to 24.3) | — | **−26.3**<br>(−50.3 to 8.6) | **−4.2**<br>(−31.4 to 34.9) |
| Goiás | **7.4**<br>(6.2 to 9.0) | **14.4**<br>(11.1 to 18.7) | — | **−18.8**<br>(−45.7 to 20.5) | **3.1**<br>(−27.1 to 46.6) |
| Mato Grosso | **12.1**<br>(9.9 to 15.0) | **14.4**<br>(10.9 to 19.2) | — | **−17.2**<br>(−46.9 to 28.2) | **9.3**<br>(−24.7 to 60.8) |
| Mato Grosso do Sul | **5.4**<br>(4.4 to 6.8) | **12.6**<br>(9.6 to 16.8) | — | **−15.2**<br>(−46.4 to 33.5) | **2.8**<br>(−31.5 to 55.8) |

**Notes.** Components are accounting contributions, not causal effects (see Eq. S1.3). Geographic composition does not apply to individual federative units (—). Totals are summarized from paired posterior changes, not reconstructed from component medians. Relative contributions are expressed as percentages of the modeled initial level of each window. UI = 95% uncertainty interval.

### Supplementary Table S4.3

Number of deaths: 2026–2035 – absolute scale.

| | Deaths (number); positive = increase | | | | |
|---|---|---|---|---|---|
| **Geographical area** | Population size<br>(95% UI) | Age composition<br>(95% UI) | Geographic composition<br>(95% UI) | Age-specific rates<br>(95% UI) | Total change<br>(95% UI) |
| **Brazil** | **185**<br>(155 to 223) | **915**<br>(736 to 1,143) | **9**<br>(−14 to 32) | **−1,167**<br>(−2,380 to 381) | **−59**<br>(−1,357 to 1,643) |
| **North** | **42**<br>(34 to 52) | **146**<br>(113 to 190) | **5**<br>(2 to 9) | **−105**<br>(−258 to 103) | **88**<br>(−85 to 331) |
| Acre | **1**<br>(1 to 1) | **7**<br>(5 to 10) | — | **−7**<br>(−17 to 5) | **1**<br>(−9 to 16) |
| Amapá | **1**<br>(1 to 1) | **5**<br>(3 to 7) | — | **−3**<br>(−9 to 5) | **2**<br>(−4 to 11) |
| Amazonas | **19**<br>(14 to 25) | **49**<br>(35 to 71) | — | **−28**<br>(−93 to 63) | **39**<br>(−33 to 150) |
| Pará | **14**<br>(11 to 19) | **69**<br>(49 to 98) | — | **−52**<br>(−151 to 88) | **31**<br>(−77 to 193) |
| Rondônia | **1**<br>(1 to 2) | **9**<br>(6 to 14) | — | **−10**<br>(−25 to 11) | **0**<br>(−16 to 25) |
| Roraima | **6**<br>(4 to 8) | **4**<br>(3 to 6) | — | **−4**<br>(−11 to 7) | **5**<br>(−3 to 19) |
| Tocantins | **1**<br>(1 to 2) | **5**<br>(3 to 8) | — | **−3**<br>(−13 to 10) | **3**<br>(−7 to 19) |
| **Northeast** | **26**<br>(22 to 32) | **335**<br>(270 to 417) | **0**<br>(−4 to 4) | **−382**<br>(−770 to 106) | **−21**<br>(−438 to 523) |
| Alagoas | **−1**<br>(−1 to −1) | **16**<br>(12 to 22) | — | **−24**<br>(−49 to 8) | **−9**<br>(−34 to 27) |
| Bahia | **4**<br>(3 to 5) | **82**<br>(59 to 112) | — | **−110**<br>(−246 to 74) | **−25**<br>(−168 to 178) |
| Ceará | **9**<br>(6 to 11) | **54**<br>(39 to 76) | — | **−49**<br>(−141 to 83) | **13**<br>(−86 to 162) |
| Maranhão | **0**<br>(−1 to 0) | **54**<br>(38 to 78) | — | **−68**<br>(−161 to 68) | **−14**<br>(−112 to 137) |
| Paraíba | **3**<br>(2 to 5) | **15**<br>(10 to 21) | — | **−22**<br>(−55 to 25) | **−4**<br>(−39 to 48) |
| Pernambuco | **6**<br>(5 to 9) | **65**<br>(46 to 92) | — | **−82**<br>(−214 to 103) | **−12**<br>(−150 to 192) |
| Piauí | **1**<br>(1 to 2) | **19**<br>(13 to 27) | — | **−20**<br>(−55 to 31) | **0**<br>(−37 to 57) |
| Rio Grande do Norte | **2**<br>(1 to 2) | **17**<br>(12 to 24) | — | **−15**<br>(−46 to 29) | **4**<br>(−29 to 53) |
| Sergipe | **1**<br>(1 to 2) | **11**<br>(7 to 16) | — | **−10**<br>(−30 to 21) | **2**<br>(−19 to 38) |

#### **Supplementary Table S4.3** (continued)

Number of deaths: 2026–2035 – absolute scale.

| | Deaths (number); positive = increase | | | | |
|---|---|---|---|---|---|
| **Geographical area** | Population size<br>(95% UI) | Age composition<br>(95% UI) | Geographic composition<br>(95% UI) | Age-specific rates<br>(95% UI) | Total change<br>(95% UI) |
| **Southeast** | **43**<br>(34 to 53) | **324**<br>(244 to 434) | **−10**<br>(−18 to −4) | **−509**<br>(−1,149 to 371) | **−154**<br>(−826 to 795) |
| Espírito Santo | **6**<br>(4 to 8) | **17**<br>(11 to 27) | — | **−21**<br>(−63 to 44) | **1**<br>(−43 to 74) |
| Minas Gerais | **9**<br>(7 to 13) | **61**<br>(42 to 87) | — | **−88**<br>(−217 to 105) | **−18**<br>(−155 to 194) |
| Rio de Janeiro | **−1**<br>(−1 to 0) | **94**<br>(63 to 143) | — | **−166**<br>(−422 to 208) | **−73**<br>(−338 to 331) |
| São Paulo | **21**<br>(16 to 28) | **146**<br>(100 to 214) | — | **−256**<br>(−673 to 373) | **−90**<br>(−523 to 582) |
| **South** | **30**<br>(24 to 39) | **89**<br>(69 to 117) | **−11**<br>(−19 to −5) | **−125**<br>(−290 to 96) | **−17**<br>(−190 to 223) |
| Paraná | **8**<br>(6 to 12) | **32**<br>(22 to 48) | — | **−48**<br>(−125 to 67) | **−7**<br>(−88 to 120) |
| Rio Grande do Sul | **−3**<br>(−5 to −2) | **41**<br>(29 to 56) | — | **−60**<br>(−161 to 81) | **−23**<br>(−126 to 126) |
| Santa Catarina | **14**<br>(10 to 20) | **16**<br>(11 to 22) | — | **−22**<br>(−60 to 34) | **7**<br>(−33 to 72) |
| **Central-West** | **29**<br>(23 to 37) | **57**<br>(43 to 76) | **1**<br>(−1 to 3) | **−65**<br>(−149 to 49) | **22**<br>(−71 to 154) |
| Federal District | **1**<br>(1 to 1) | **6**<br>(4 to 8) | — | **−8**<br>(−16 to 3) | **−1**<br>(−10 to 11) |
| Goiás | **9**<br>(6 to 12) | **17**<br>(12 to 24) | — | **−22**<br>(−54 to 25) | **4**<br>(−31 to 57) |
| Mato Grosso | **16**<br>(12 to 23) | **20**<br>(13 to 29) | — | **−23**<br>(−65 to 40) | **13**<br>(−33 to 87) |
| Mato Grosso do Sul | **6**<br>(4 to 8) | **13**<br>(9 to 19) | — | **−15**<br>(−48 to 36) | **3**<br>(−32 to 60) |

**Notes.** Components are accounting contributions, not causal effects (see Eq. S1.3). Geographic composition does not apply to individual federative units (—). Totals are summarized from paired posterior changes, not reconstructed from component medians. Absolute contributions are in numbers of deaths. UI = 95% uncertainty interval.

### Supplementary Table S4.4

Crude TB incidence rate: demographic penalty and annual reductions required in 2030.

| | 2030 counterfactual burden (2023 rates) | | Penalty | Growth (+ = increase) | Required annual reduction 2023–2030 (+ = reduction) | |
|---|---|---|---|---|---|---|
| **Geographical area** | Projected ages<br>per 100,000 (95% UI) | Ages fixed at 2023<br>per 100,000 (95% UI) | Demographic penalty<br>% (95% UI) | 2015–2023<br>%/year (95% UI) | Projected ages<br>%/year (95% UI) | Ages fixed at 2023<br>%/year (95% UI) |
| **Brazil** | **35.9**<br>(30.9 to 41.2) | **35.0**<br>(30.0 to 40.3) | **2.6**<br>(1.4 to 3.9) | **1.0**<br>(0.9 to 1.1) | **21.7**<br>(21.6 to 21.9) | **21.4**<br>(21.3 to 21.6) |
| **North** | **52.8**<br>(45.3 to 60.8) | **50.6**<br>(43.2 to 58.6) | **4.3**<br>(2.9 to 5.7) | **2.6**<br>(2.4 to 2.8) | **23.4**<br>(23.2 to 23.5) | **22.9**<br>(22.7 to 23.1) |
| Acre | **61.1**<br>(52.4 to 70.5) | **57.6**<br>(49.3 to 66.7) | **6.0**<br>(4.4 to 7.6) | **2.8**<br>(2.5 to 3.2) | **23.7**<br>(23.4 to 24.0) | **23.0**<br>(22.8 to 23.3) |
| Amapá | **53.6**<br>(45.4 to 62.5) | **50.8**<br>(42.7 to 59.5) | **5.6**<br>(3.8 to 7.5) | **4.3**<br>(3.9 to 4.6) | **24.8**<br>(24.6 to 25.1) | **24.2**<br>(24.0 to 24.5) |
| Amazonas | **90.8**<br>(78.0 to 104.4) | **86.5**<br>(74.0 to 100.0) | **4.9**<br>(3.6 to 6.3) | **3.5**<br>(3.2 to 3.8) | **24.1**<br>(24.0 to 24.3) | **23.6**<br>(23.4 to 23.9) |
| Pará | **43.4**<br>(37.0 to 50.3) | **41.5**<br>(35.3 to 48.3) | **4.5**<br>(2.9 to 6.0) | **1.2**<br>(0.9 to 1.5) | **22.1**<br>(21.8 to 22.4) | **21.6**<br>(21.3 to 21.8) |
| Rondônia | **32.7**<br>(28.0 to 37.9) | **31.3**<br>(26.6 to 36.4) | **4.7**<br>(3.2 to 6.4) | **3.1**<br>(2.8 to 3.5) | **23.8**<br>(23.4 to 24.1) | **23.3**<br>(23.0 to 23.6) |
| Roraima | **43.1**<br>(36.1 to 50.9) | **41.4**<br>(34.6 to 49.0) | **4.1**<br>(2.5 to 5.7) | **3.0**<br>(2.6 to 3.3) | **23.6**<br>(23.3 to 23.8) | **23.2**<br>(22.8 to 23.4) |
| Tocantins | **23.6**<br>(20.1 to 27.5) | **22.7**<br>(19.2 to 26.5) | **4.3**<br>(2.7 to 6.0) | **4.1**<br>(3.6 to 4.6) | **24.6**<br>(24.2 to 25.0) | **24.1**<br>(23.7 to 24.5) |
| **Northeast** | **36.8**<br>(31.8 to 42.1) | **35.5**<br>(30.6 to 40.7) | **3.6**<br>(2.2 to 5.0) | **1.1**<br>(0.9 to 1.3) | **21.9**<br>(21.8 to 22.1) | **21.5**<br>(21.4 to 21.7) |
| Alagoas | **31.6**<br>(27.2 to 36.2) | **30.5**<br>(26.2 to 35.0) | **3.5**<br>(2.0 to 5.1) | **0.9**<br>(0.5 to 1.3) | **21.7**<br>(21.4 to 22.1) | **21.4**<br>(21.0 to 21.7) |
| Bahia | **36.7**<br>(31.8 to 42.0) | **35.6**<br>(30.7 to 40.8) | **3.3**<br>(1.7 to 5.0) | **1.6**<br>(1.2 to 1.9) | **22.3**<br>(22.0 to 22.6) | **21.9**<br>(21.6 to 22.2) |
| Ceará | **37.4**<br>(32.3 to 42.9) | **36.3**<br>(31.1 to 41.8) | **3.2**<br>(1.7 to 4.7) | **−0.02**<br>(−0.27 to 0.21) | **20.9**<br>(20.6 to 21.1) | **20.5**<br>(20.3 to 20.7) |
| Maranhão | **38.9**<br>(33.3 to 45.0) | **37.0**<br>(31.5 to 42.9) | **5.2**<br>(3.7 to 6.8) | **2.6**<br>(2.2 to 2.9) | **23.4**<br>(23.1 to 23.7) | **22.8**<br>(22.5 to 23.1) |
| Paraíba | **29.9**<br>(25.6 to 34.5) | **28.9**<br>(24.7 to 33.5) | **3.3**<br>(2.0 to 4.6) | **0.9**<br>(0.5 to 1.2) | **21.7**<br>(21.4 to 22.1) | **21.3**<br>(21.0 to 21.6) |
| Pernambuco | **42.5**<br>(36.6 to 48.8) | **41.1**<br>(35.3 to 47.3) | **3.5**<br>(2.2 to 4.8) | **0.25**<br>(−0.01 to 0.51) | **21.1**<br>(20.9 to 21.4) | **20.8**<br>(20.5 to 21.0) |
| Piauí | **36.0**<br>(30.9 to 41.5) | **34.9**<br>(29.8 to 40.3) | **3.3**<br>(1.9 to 4.9) | **2.7**<br>(2.4 to 3.1) | **23.3**<br>(23.0 to 23.6) | **23.0**<br>(22.6 to 23.3) |
| Rio Grande do Norte | **33.3**<br>(28.6 to 38.4) | **32.1**<br>(27.5 to 37.1) | **3.8**<br>(2.3 to 5.4) | **1.0**<br>(0.7 to 1.3) | **21.9**<br>(21.6 to 22.2) | **21.4**<br>(21.2 to 21.7) |
| Sergipe | **30.2**<br>(25.9 to 34.7) | **28.9**<br>(24.8 to 33.4) | **4.3**<br>(2.8 to 5.9) | **1.3**<br>(1.0 to 1.6) | **22.2**<br>(21.8 to 22.5) | **21.7**<br>(21.4 to 22.0) |

#### **Supplementary Table S4.4** (continued)

Crude TB incidence rate: demographic penalty and annual reductions required in 2030.

| | 2030 counterfactual burden (2023 rates) | | Penalty | Growth (+ = increase) | Required annual reduction 2023–2030 (+ = reduction) | |
|---|---|---|---|---|---|---|
| **Geographical area** | Projected ages<br>per 100,000 (95% UI) | Ages fixed at 2023<br>per 100,000 (95% UI) | Demographic penalty<br>% (95% UI) | 2015–2023<br>%/year (95% UI) | Projected ages<br>%/year (95% UI) | Ages fixed at 2023<br>%/year (95% UI) |
| **Southeast** | **36.3**<br>(31.2 to 41.7) | **35.5**<br>(30.4 to 41.0) | **2.1**<br>(0.9 to 3.4) | **0.6**<br>(0.5 to 0.8) | **21.3**<br>(21.1 to 21.5) | **21.1**<br>(20.9 to 21.2) |
| Espírito Santo | **30.0**<br>(25.8 to 34.6) | **29.1**<br>(25.0 to 33.7) | **3.0**<br>(1.6 to 4.5) | **0.6**<br>(0.2 to 1.0) | **21.4**<br>(21.0 to 21.9) | **21.1**<br>(20.7 to 21.4) |
| Minas Gerais | **25.2**<br>(21.5 to 29.2) | **24.6**<br>(21.0 to 28.6) | **2.4**<br>(1.1 to 3.7) | **2.5**<br>(2.2 to 2.8) | **23.0**<br>(22.7 to 23.3) | **22.7**<br>(22.5 to 23.0) |
| Rio de Janeiro | **62.8**<br>(54.5 to 71.5) | **61.6**<br>(53.3 to 70.4) | **1.9**<br>(0.6 to 3.2) | **1.0**<br>(0.8 to 1.2) | **21.6**<br>(21.4 to 21.8) | **21.4**<br>(21.3 to 21.6) |
| São Paulo | **32.6**<br>(27.7 to 37.9) | **31.9**<br>(27.1 to 37.3) | **2.1**<br>(0.8 to 3.4) | **−0.1**<br>(−0.3 to 0.2) | **20.7**<br>(20.4 to 21.1) | **20.5**<br>(20.2 to 20.7) |
| **South** | **28.0**<br>(23.9 to 32.5) | **27.4**<br>(23.3 to 31.9) | **2.1**<br>(0.9 to 3.4) | **0.25**<br>(−0.01 to 0.52) | **20.9**<br>(20.6 to 21.2) | **20.7**<br>(20.4 to 20.9) |
| Paraná | **23.9**<br>(20.5 to 27.6) | **23.3**<br>(19.9 to 26.9) | **2.7**<br>(1.6 to 3.8) | **1.8**<br>(1.5 to 2.1) | **22.4**<br>(22.1 to 22.8) | **22.1**<br>(21.8 to 22.4) |
| Rio Grande do Sul | **37.5**<br>(31.8 to 43.9) | **36.9**<br>(31.1 to 43.3) | **1.7**<br>(0.4 to 3.1) | **−0.1**<br>(−0.5 to 0.2) | **20.6**<br>(20.2 to 21.0) | **20.4**<br>(20.1 to 20.8) |
| Santa Catarina | **21.7**<br>(18.4 to 25.3) | **21.4**<br>(18.0 to 25.0) | **1.5**<br>(0.1 to 2.9) | **−0.5**<br>(−0.8 to −0.1) | **20.3**<br>(19.9 to 20.7) | **20.1**<br>(19.8 to 20.4) |
| **Central-West** | **27.5**<br>(23.5 to 31.8) | **26.7**<br>(22.7 to 31.0) | **2.9**<br>(1.6 to 4.3) | **2.2**<br>(2.0 to 2.4) | **22.9**<br>(22.7 to 23.1) | **22.6**<br>(22.4 to 22.8) |
| Federal District | **21.2**<br>(18.0 to 24.8) | **20.4**<br>(17.2 to 24.0) | **3.8**<br>(2.0 to 5.8) | **3.5**<br>(3.2 to 3.8) | **24.0**<br>(23.8 to 24.3) | **23.6**<br>(23.4 to 23.8) |
| Goiás | **20.6**<br>(17.5 to 24.0) | **20.0**<br>(16.9 to 23.4) | **3.0**<br>(1.6 to 4.4) | **4.1**<br>(3.8 to 4.5) | **24.4**<br>(24.1 to 24.8) | **24.1**<br>(23.8 to 24.4) |
| Mato Grosso | **40.1**<br>(34.3 to 46.5) | **39.2**<br>(33.4 to 45.7) | **2.3**<br>(1.0 to 3.6) | **0.8**<br>(0.5 to 1.1) | **21.5**<br>(21.3 to 21.8) | **21.3**<br>(21.0 to 21.5) |
| Mato Grosso do Sul | **34.0**<br>(29.2 to 39.2) | **33.0**<br>(28.2 to 38.2) | **3.0**<br>(1.9 to 4.1) | **1.1**<br>(0.8 to 1.4) | **21.8**<br>(21.5 to 22.1) | **21.5**<br>(21.2 to 21.8) |

**Notes.** Counterfactual burdens use 2023 age-specific rates, the 2030 geographic composition, and (for deaths) the 2030 population size. Only age composition differs; these are not model forecasts. Penalty = relative excess under projected vs fixed age composition. Historical growth: positive = increase; required annual reduction: positive = reduction. See Eq. S1.2. End TB comparisons exclude HIV-associated TB. UI = 95% uncertainty interval.

### Supplementary Table S4.4

TB deaths: demographic penalty and annual reductions required in 2030.

| | 2030 counterfactual burden (2023 rates) | | Penalty | Growth (+ = increase) | Required annual reduction 2023–2030 (+ = reduction) | |
|---|---|---|---|---|---|---|
| **Geographical area** | Projected ages<br>number (95% UI) | Ages fixed at 2023<br>number (95% UI) | Demographic penalty<br>% (95% UI) | 2015–2023<br>%/year (95% UI) | Projected ages<br>%/year (95% UI) | Ages fixed at 2023<br>%/year (95% UI) |
| **Brazil** | **8,238**<br>(7,656 to 8,832) | **7,415**<br>(6,897 to 7,944) | **11.1**<br>(10.9 to 11.3) | **3.1**<br>(3.0 to 3.2) | **31.8**<br>(31.7 to 31.9) | **30.8**<br>(30.7 to 30.8) |
| **North** | **899**<br>(810 to 993) | **780**<br>(703 to 861) | **15.2**<br>(15.0 to 15.5) | **4.3**<br>(4.2 to 4.5) | **33.3**<br>(33.2 to 33.5) | **32.0**<br>(31.8 to 32.1) |
| Acre | **44**<br>(37 to 52) | **38**<br>(32 to 44) | **16.5**<br>(16.0 to 17.0) | **3.9**<br>(3.5 to 4.3) | **32.8**<br>(32.6 to 33.1) | **31.4**<br>(31.1 to 31.6) |
| Amapá | **26**<br>(22 to 31) | **23**<br>(19 to 26) | **16.2**<br>(15.6 to 16.8) | **5.0**<br>(4.6 to 5.4) | **33.6**<br>(33.3 to 33.9) | **32.2**<br>(31.9 to 32.5) |
| Amazonas | **288**<br>(249 to 331) | **249**<br>(216 to 287) | **15.5**<br>(15.1 to 16.0) | **4.8**<br>(4.5 to 5.1) | **33.8**<br>(33.6 to 34.0) | **32.4**<br>(32.2 to 32.6) |
| Pará | **416**<br>(363 to 473) | **359**<br>(313 to 408) | **16.0**<br>(15.6 to 16.4) | **3.9**<br>(3.6 to 4.2) | **32.9**<br>(32.7 to 33.1) | **31.4**<br>(31.2 to 31.7) |
| Rondônia | **60**<br>(51 to 71) | **52**<br>(44 to 61) | **15.8**<br>(15.2 to 16.4) | **4.0**<br>(3.7 to 4.4) | **32.9**<br>(32.6 to 33.1) | **31.4**<br>(31.2 to 31.7) |
| Roraima | **29**<br>(24 to 34) | **26**<br>(22 to 30) | **12.0**<br>(11.5 to 12.5) | **8.0**<br>(7.5 to 8.4) | **37.0**<br>(36.7 to 37.3) | **35.9**<br>(35.6 to 36.2) |
| Tocantins | **35**<br>(30 to 41) | **31**<br>(26 to 36) | **14.0**<br>(13.5 to 14.4) | **4.8**<br>(4.4 to 5.2) | **33.4**<br>(33.1 to 33.7) | **32.2**<br>(31.8 to 32.5) |
| **Northeast** | **2,612**<br>(2,394 to 2,834) | **2,313**<br>(2,122 to 2,508) | **12.9**<br>(12.7 to 13.1) | **2.0**<br>(1.9 to 2.1) | **31.0**<br>(30.9 to 31.1) | **29.8**<br>(29.7 to 29.9) |
| Alagoas | **125**<br>(108 to 144) | **110**<br>(95 to 127) | **13.9**<br>(13.5 to 14.4) | **1.7**<br>(1.4 to 2.1) | **30.7**<br>(30.4 to 31.0) | **29.4**<br>(29.1 to 29.7) |
| Bahia | **666**<br>(588 to 746) | **592**<br>(523 to 662) | **12.6**<br>(12.2 to 13.0) | **1.7**<br>(1.5 to 1.9) | **30.6**<br>(30.5 to 30.8) | **29.5**<br>(29.3 to 29.6) |
| Ceará | **401**<br>(351 to 452) | **354**<br>(311 to 399) | **13.2**<br>(12.9 to 13.6) | **2.1**<br>(1.8 to 2.4) | **31.2**<br>(31.0 to 31.4) | **30.0**<br>(29.7 to 30.2) |
| Maranhão | **374**<br>(324 to 430) | **326**<br>(283 to 374) | **14.8**<br>(14.4 to 15.1) | **3.3**<br>(3.2 to 3.4) | **32.0**<br>(31.9 to 32.1) | **30.7**<br>(30.6 to 30.8) |
| Paraíba | **140**<br>(120 to 161) | **126**<br>(108 to 145) | **11.0**<br>(10.7 to 11.4) | **3.0**<br>(2.7 to 3.3) | **31.7**<br>(31.5 to 32.0) | **30.7**<br>(30.4 to 30.9) |
| Pernambuco | **558**<br>(492 to 626) | **499**<br>(440 to 559) | **11.9**<br>(11.6 to 12.2) | **0.9**<br>(0.7 to 1.2) | **30.1**<br>(29.8 to 30.3) | **28.9**<br>(28.7 to 29.1) |
| Piauí | **143**<br>(122 to 165) | **126**<br>(108 to 146) | **13.4**<br>(12.9 to 13.8) | **3.9**<br>(3.5 to 4.2) | **32.4**<br>(32.2 to 32.7) | **31.2**<br>(31.0 to 31.5) |
| Rio Grande do Norte | **128**<br>(109 to 149) | **113**<br>(96 to 131) | **13.6**<br>(13.0 to 14.1) | **2.3**<br>(1.9 to 2.7) | **31.3**<br>(31.0 to 31.6) | **30.0**<br>(29.7 to 30.3) |
| Sergipe | **75**<br>(64 to 87) | **65**<br>(56 to 76) | **14.6**<br>(14.0 to 15.1) | **2.4**<br>(2.0 to 2.8) | **31.5**<br>(31.2 to 31.8) | **30.2**<br>(29.8 to 30.5) |

### **Supplementary Table S4.4** (continued)

TB deaths: demographic penalty and annual reductions required in 2030.

| | 2030 counterfactual burden (2023 rates) | | Penalty | Growth (+ = increase) | Required annual reduction 2023–2030 (+ = reduction) | |
|---|---|---|---|---|---|---|
| **Geographical area** | Projected ages<br>number (95% UI) | Ages fixed at 2023<br>number (95% UI) | Demographic penalty<br>% (95% UI) | 2015–2023<br>%/year (95% UI) | Projected ages<br>%/year (95% UI) | Ages fixed at 2023<br>%/year (95% UI) |
| **Southeast** | **3,417**<br>(3,163 to 3,677) | **3,116**<br>(2,887 to 3,353) | **9.6**<br>(9.4 to 9.9) | **3.3**<br>(3.1 to 3.5) | **31.7**<br>(31.5 to 31.8) | **30.8**<br>(30.6 to 30.9) |
| Espírito Santo | **147**<br>(127 to 169) | **132**<br>(114 to 151) | **11.9**<br>(11.3 to 12.5) | **4.8**<br>(4.4 to 5.2) | **33.3**<br>(33.0 to 33.5) | **32.2**<br>(31.9 to 32.4) |
| Minas Gerais | **530**<br>(471 to 591) | **473**<br>(421 to 528) | **12.0**<br>(11.6 to 12.4) | **3.3**<br>(2.9 to 3.6) | **31.9**<br>(31.7 to 32.2) | **30.8**<br>(30.6 to 31.1) |
| Rio de Janeiro | **1,047**<br>(941 to 1,159) | **962**<br>(865 to 1,064) | **8.9**<br>(8.5 to 9.2) | **1.0**<br>(0.7 to 1.3) | **29.7**<br>(29.5 to 29.9) | **28.9**<br>(28.7 to 29.1) |
| São Paulo | **1,691**<br>(1,534 to 1,857) | **1,552**<br>(1,408 to 1,704) | **9.0**<br>(8.7 to 9.3) | **4.9**<br>(4.6 to 5.2) | **32.8**<br>(32.6 to 33.1) | **32.0**<br>(31.8 to 32.2) |
| **South** | **856**<br>(779 to 939) | **775**<br>(706 to 849) | **10.5**<br>(10.2 to 10.8) | **4.1**<br>(3.9 to 4.3) | **32.5**<br>(32.3 to 32.7) | **31.5**<br>(31.3 to 31.7) |
| Paraná | **288**<br>(254 to 327) | **258**<br>(227 to 293) | **11.6**<br>(11.1 to 12.0) | **4.5**<br>(4.2 to 4.9) | **33.0**<br>(32.7 to 33.3) | **31.9**<br>(31.7 to 32.2) |
| Rio Grande do Sul | **423**<br>(376 to 476) | **386**<br>(342 to 433) | **9.7**<br>(9.3 to 10.2) | **3.3**<br>(2.9 to 3.6) | **31.6**<br>(31.3 to 31.8) | **30.6**<br>(30.4 to 30.9) |
| Santa Catarina | **144**<br>(125 to 165) | **130**<br>(113 to 149) | **10.6**<br>(10.3 to 11.0) | **5.9**<br>(5.7 to 6.2) | **34.6**<br>(34.4 to 34.8) | **33.6**<br>(33.4 to 33.8) |
| **Central-West** | **453**<br>(408 to 501) | **403**<br>(363 to 445) | **12.5**<br>(12.2 to 12.8) | **4.6**<br>(4.4 to 4.8) | **33.4**<br>(33.2 to 33.5) | **32.3**<br>(32.1 to 32.4) |
| Federal District | **37**<br>(32 to 43) | **32**<br>(27 to 37) | **17.7**<br>(17.0 to 18.3) | **3.7**<br>(3.3 to 4.0) | **32.8**<br>(32.5 to 33.1) | **31.2**<br>(30.9 to 31.5) |
| Goiás | **138**<br>(120 to 158) | **123**<br>(107 to 141) | **12.3**<br>(11.9 to 12.7) | **3.9**<br>(3.7 to 4.2) | **32.9**<br>(32.7 to 33.1) | **31.8**<br>(31.6 to 32.0) |
| Mato Grosso | **160**<br>(138 to 185) | **144**<br>(123 to 165) | **11.7**<br>(11.2 to 12.2) | **4.7**<br>(4.3 to 5.2) | **33.7**<br>(33.4 to 34.1) | **32.7**<br>(32.4 to 33.0) |
| Mato Grosso do Sul | **117**<br>(100 to 136) | **106**<br>(91 to 123) | **10.4**<br>(10.0 to 10.8) | **5.5**<br>(5.1 to 5.8) | **33.7**<br>(33.4 to 34.0) | **32.8**<br>(32.5 to 33.0) |

**Notes.** Counterfactual burdens use 2023 age-specific rates, the 2030 geographic composition, and (for deaths) the 2030 population size. Only age composition differs; these are not model forecasts. Penalty = relative excess under projected vs fixed age composition. Historical growth: positive = increase; required annual reduction: positive = reduction. See Eq. S1.2. End TB comparisons exclude HIV-associated TB. UI = 95% uncertainty interval.
